# Cochlear Wavefield Tomography

**DOI:** 10.64898/2026.12.06.26369781

**Authors:** Zakarya Hadj-Allal, Antti A. Mäkitie, Antti Aarnisalo

## Abstract

Cochlear Wavefield Tomography (CWT) is an acoustic tomographic modality that inverts the retrograde traveling wavefield to map the cellular structure and function of the in situ organ of Corti. Encased in temporal bone, the organ cannot be biopsied without permanent deafness and remains the last human organ inaccessible to in situ imaging. Because no living, cadaveric or bioengineered ear can supply cellular ground truth, we built an end-to-end, anatomically authentic digital twin of the complete human auditory apparatus (CWT-Auris), which reproduces spontaneous and distortion-product emissions and eardrum vibration modes it was never fitted to, and evaluated CWT across 17,768 virtual ears on six human temporal-bone anatomies from cone-beam computed tomography (CT) and optical micro-slicing (five held out), checked on CT scans of 27 further temporal bones. CWT separates lesions 0.30 mm apart and localizes single lesions to 3 to 7 µm (0.50 mm and 24 to 48 µm across anatomies), against a theoretical two-point limit of 55 to 68 µm. CWT counts outer hair cells within 9 to 14% and inner hair cells to a median error of 5.5 cells per lesion using averaged ear-canal electrocochleography, and infers the objective audiogram to 2.6 dB. From the same wavefield, CWT tracks intracranial pressure, resolves perilymph viscosity, places lesions on clinical CT through Fusion CWT-CT, and concentrates acoustic energy at selected cochlear locations through Targeted Acoustic Wavefield Focusing (TAWF). This virtual clinical trial establishes the foundation for first-in-human evaluation of the cochlear echo, which encodes the cellular structure and function of the in situ organ of Corti, as a non-invasive spatial coordinate system for inner-ear medicine.

## INTRODUCTION

Medical imaging has transformed modern medicine and rendered human organs directly visible in situ: the brain via magnetic resonance imaging (MRI), the retina via optical coherence tomography (OCT), and the heart via echocardiography (*1*). Yet throughout medical history, the organ of Corti, the sensory organ of human hearing, has remained inaccessible to non-invasive in situ imaging (*2, 3*).

Encased within the temporal bone, the densest bone in the human skeleton, the cochlea, which houses the organ of Corti, cannot be resolved cellularly by radiography or high-field MRI (*4, 5*), nor can it be biopsied in a living patient without causing immediate, permanent deafness. Medical treatises and recent reviews (*6*), medical consensus (*3*), and biomedical agencies (*2*) have therefore held the living organ of Corti to be an inaccessible “black box” (*4*), with no method or clinical tool that can spatially resolve cellular function or pathology within the intact human inner ear (*7*). The anatomical inaccessibility of an organ, however, does not imply the inaccessibility of the physical information it generates.

Here, we present Cochlear Wavefield Tomography (CWT), an acoustic tomographic imaging modality that inverts retrograde traveling wavefields emitted from the inner ear to map the cellular structure and function of the organ of Corti at sub-millimeter structural and functional resolution in situ (Fig. 1; Fig. 2; Fig. 3; Fig. 4).

**Fig. 1.**
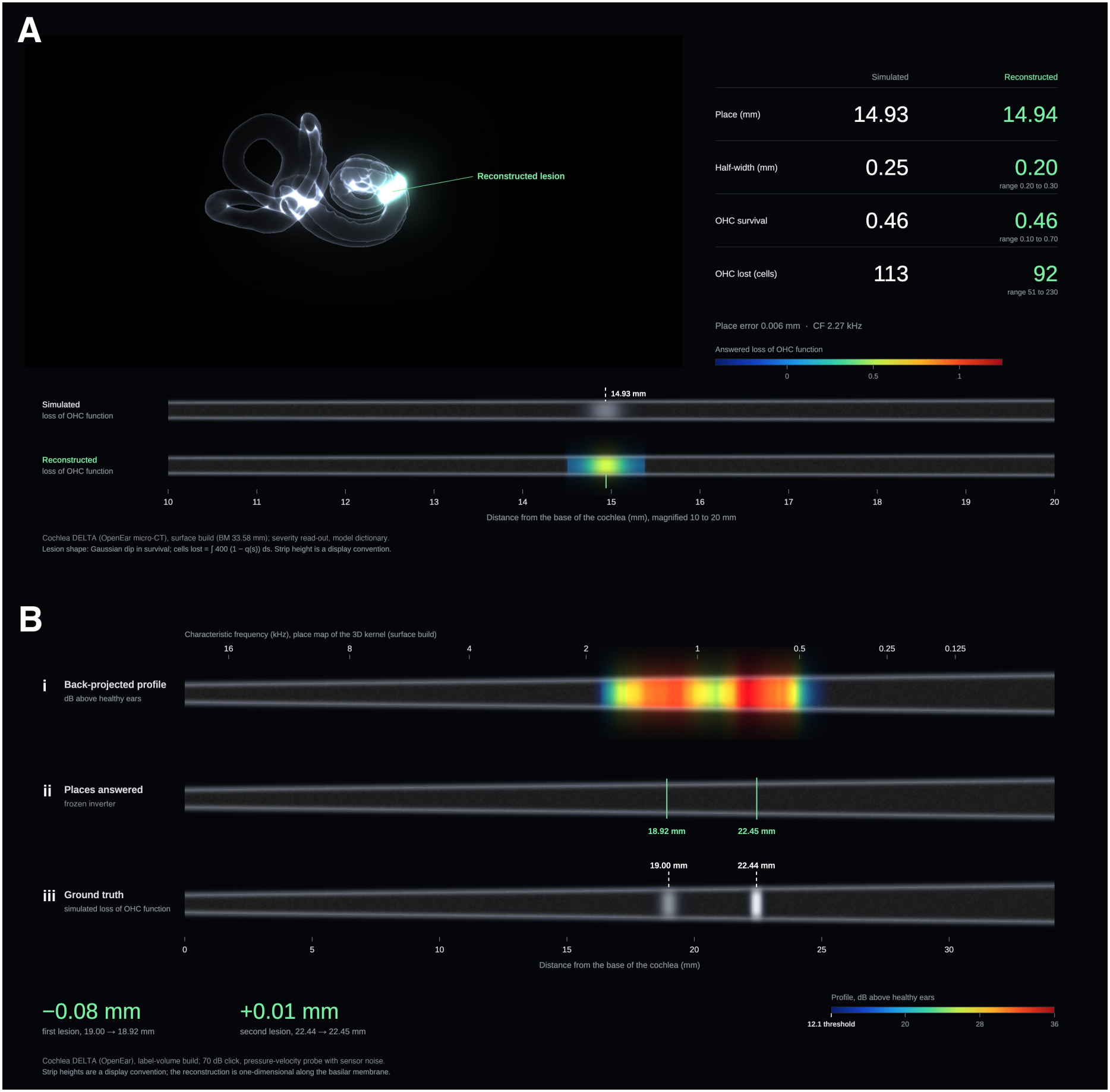
Cochlear tomograph of a virtual human ear. **(A)** One virtual human cochlea (DELTA, OpenEar surface build), one representative case of the 16 held-back lesions (error 0.01 mm, against a median 0.42 mm over the 16), ear-canal recording of a 1 to 4 kHz chirp at 35, 45, 55 and 65 dB. True lesion 14.93 mm from the base, half-width 0.25 mm, OHC survival 0.46; the locked severity readout answered 14.94 mm, 0.20 mm (range 0.20 to 0.30) and 0.46 (range 0.10 to 0.70). OHCs lost at 400 cells per millimeter: 113 true, 92 answered (range 51 to 230). Color on the anatomy and lower strip, answered loss of OHC function; upper strip, true loss; strips show 10 to 20 mm. **(B)** Two focal OHC lesions resolved from one recording in DELTA (label-volume build, basilar membrane 34.14 mm): 19.00 mm from the base (half-width 0.43 mm, 59% loss) and 22.44 mm (half-width 0.26 mm, 86% loss), 3.44 mm apart. (i) Back-projected profile of the 70 dB click, decibels above healthy ears, above threshold. (ii) Places answered by the locked CWT Reader Engine, 18.92 and 22.45 mm (errors 0.08 and 0.01 mm). (iii) True loss of OHC function. The frequency axis is the surface build’s place map. No prior on the number of lesions. Strip height is a display convention.

**Fig. 2.**
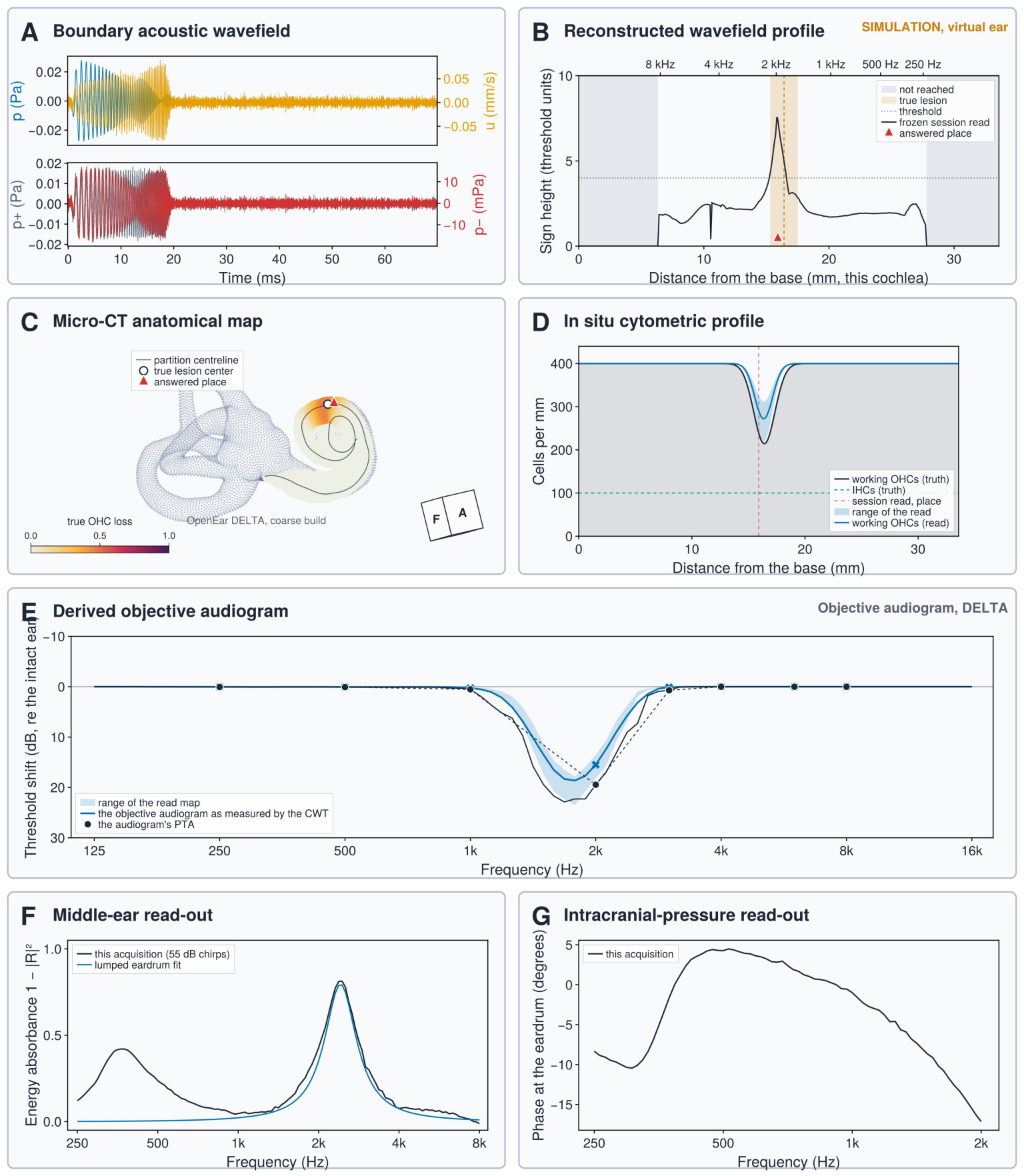
Multimodal CWT readout of a middle-turn lesion from one ear-canal acquisition. A broad middle-turn lesion on the DELTA cochlea and its readouts. **(A)** Ear-canal pressure p(t) and particle velocity u(t) of the mid chirp (55 dB SPL, 1 to 4 kHz in 20 ms) and their forward and backward waves p± = (p ± ρc u)/2; the backward wave carries the cochlear echo (peak 18.14 mPa). **(B)** Locked session reconstruction along the duct (gray, outside its reach): estimated locus 15.91 mm, true lesion 16.41 mm (half-width 1.10 mm, 46% loss). **(C)** OpenEar DELTA labyrinth (coarse build) as a point cloud, partition colored by true loss; the locus lies at (27.40, 20.43, 42.68) mm in the right-anterior-superior frame. **(D)** Working outer hair cells per millimeter, truth (black; 400 per mm intact) against the reconstructed census (blue band): 3166 against 3347 between 11 and 20 mm; compression slope 0.044 dB/dB. **(E)** Objective audiogram from the reconstructed map (blue band) against the pure-tone audiogram (PTA; black), here the forward model’s threshold of the true map; median absolute difference at 1 to 4 kHz 0.4 dB, largest true shift 19.5 dB. **(F)** Energy absorbance 1 − |R|² of the three 55 dB chirps with the fitted lumped eardrum: canal 24.4 mm, resonance 2416 Hz. **(G)** Phase of the returned wave at the eardrum, 250 Hz to 2 kHz, the quantity annular-ligament stiffness moves; without a reference state no change is estimated.

**Fig. 3.**
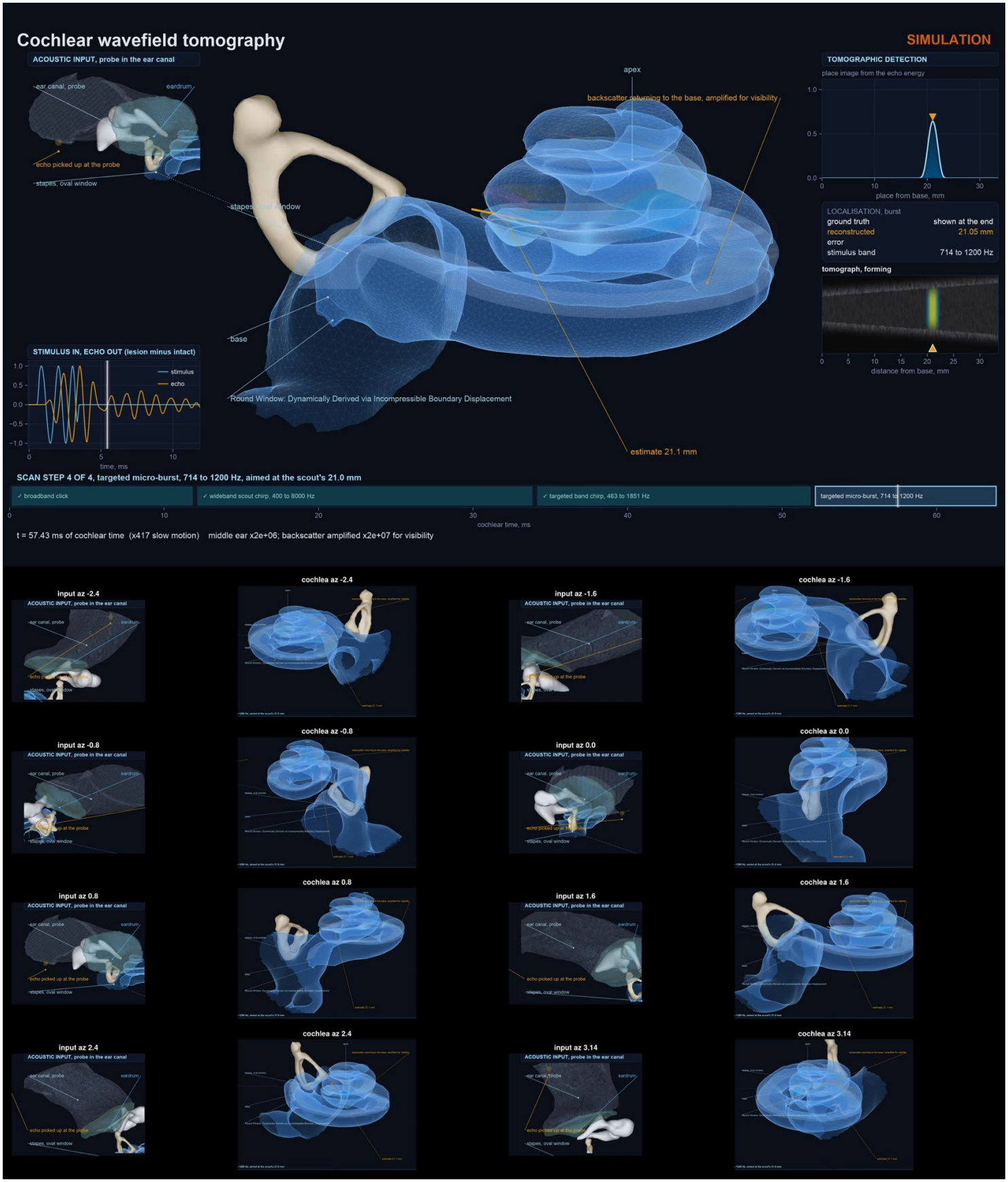
The CWT-Auris digital twin of the human ear. Top, one frame of a rendered CWT examination at 57.43 ms of cochlear time, shown 417 times slower than real time. Top left, the probe in the ear canal drives the eardrum and ossicles, and the cochlear echo returns to the probe. Center, the three-dimensional cochlea with the stapes at the oval window, the base, the apex and the round window, whose motion follows from incompressible boundary displacement; the backscatter from a lesion returns toward the base (amplified 2 × 10^7^ for visibility; middle-ear motion amplified 2 × 10^6^). Lower left, the stimulus and the echo (lesion minus intact ear) at the probe. Right, the place image formed from the echo energy, an illustrative place estimate from that energy (21.05 mm from the base; stimulus band 714 to 1200 Hz) and the tomograph of this estimate forming along the cochlear partition; the CWT Reader Engine places this lesion at 19.92 mm (sealed lesion, 19.22 mm). Bottom, the four scan steps across 60 ms of cochlear time: a broadband click, a wideband scout chirp (400 to 8000 Hz), a targeted band chirp (463 to 1851 Hz) and a targeted micro-burst (714 to 1200 Hz) aimed at the scout’s estimate of 21.0 mm. Below, the same moment rendered from eight camera azimuths (−2.4 to 3.14 rad), each shown for the ear-canal input and for the cochlea. Anatomy adapted from temporal bone DELTA (OpenEar, Sieber et al. 2019, CC BY 4.0).

**Fig. 4.**
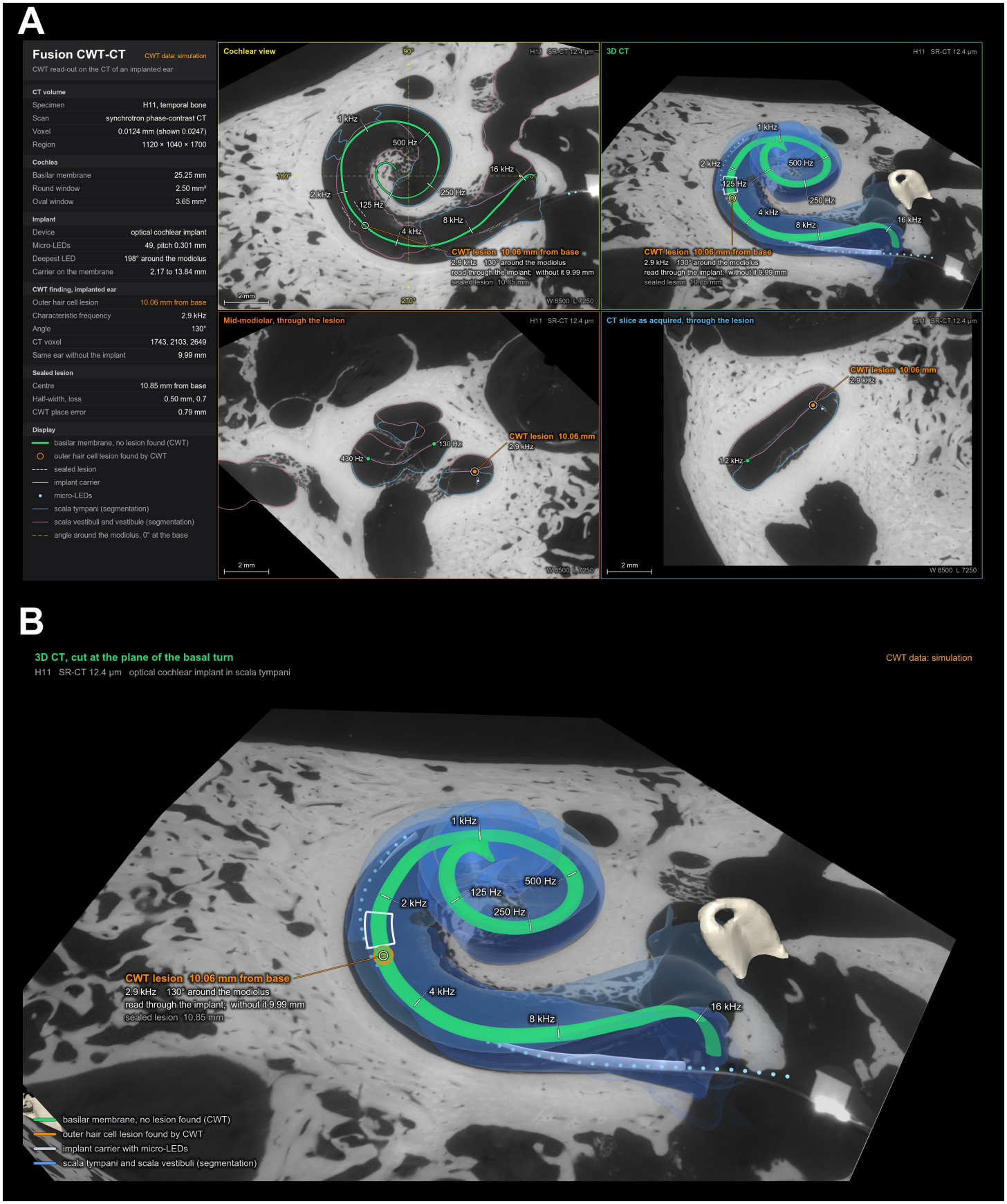
Fusion CWT-CT on the synchrotron CT of a human temporal bone with an optical cochlear implant. **(A)** Synchrotron phase-contrast CT of temporal bone H11 (12.4 µm voxels, shown binned to 24.7 µm), implanted through the round window with an optical cochlear implant carrying 49 micro-LEDs at 0.301 mm pitch in scala tympani, and the CWT readout of the virtual ear built on this bone (basilar membrane 25.25 mm). Top, cochlear view in the plane of the basal turn and the CT in 3D; bottom, mid-modiolar plane and the acquired CT slice through the lesion. Green, basilar membrane where CWT found no lesion; orange circle, outer-hair-cell lesion found by the CWT Reader Engine fixed on the DELTA reference anatomy, 10.06 mm from the base with the implant in place (characteristic frequency 2.9 kHz, 130° around the modiolus) and 9.99 mm without it; white dashed outline, sealed lesion at 10.85 mm (half-width 0.50 mm, loss 0.70), place error 0.79 mm. Gray, implant carrier (2.17 to 13.84 mm along the basilar membrane); light blue, micro-LEDs; blue and pink contours, scala tympani and scala vestibuli segmented on this CT. Frequencies follow the Greenwood map scaled to the ear’s basilar-membrane length; angles are measured about the modiolus from the basal end of the basilar membrane. **(B)** The cochlear view in 3D: the CT cut at the basal-turn plane and rendered as bone surface, with stapes footplate, scalae, implant carrier, micro-LEDs and basilar membrane. Scale bars, 2 mm.

The development of CWT required reassessing three fundamental assumptions. The first held that imaging the organ of Corti required radiation, magnetic fields, or invasive surgical probes through the otic capsule; instead, CWT uses a non-invasive acoustic probe delivering and recording wavefields from the ear canal. The second reduced the backward echo emitted from the cochlea (*8*) to a scalar pass or refer; CWT uses this retrograde echo as its imaging contrast to solve the spatial inverse-scattering problem of the organ of Corti. The third assumed that validating cellular imaging accuracy requires an empirical biological reference, a requirement that runs directly into the otological ground-truth paradox: verification demands a reference standard against which reconstructions can be compared, yet the living human organ cannot be sampled and the active mechanics of hearing cease at death. In the human cochlea, the act of obtaining cellular ground truth destroys the physiological state one seeks to measure. As a result, no physical or biological proxy can supply that complete reference. Cadaveric temporal bones lose the endocochlear potential and the active cochlear amplification that defines living hearing within minutes of death, and incur up to 20% shrinkage during histological processing (*4, 9*). Animal cochleae are likewise unsuitable, differing from the human in duct geometry, frequency map, and outer hair cell distribution. Stem-cell organoids also fall short, forming unpatterned spherical cysts without the three-dimensional (3D) spiral, stiffness gradient, and fluid-coupled traveling wave of the cochlear duct (*10*). Without any viable ex vivo, animal, or in vitro benchmark, testing a CWT probe first on living human ears would return recordings with no means of verifying a single predicted lesion.

We resolved this paradox, and bypassed the reliance on biological reference tissue, with the CWT Human Auditory Apparatus Digital Twin Engine (CWT-Auris), an end-to-end, anatomically authentic digital twin of the complete human auditory apparatus (Fig. 5). It couples 3D perilymph fluidics, active cellular electromotility, neuroelectrophysiology, and ossicular biomechanics within temporal-bone anatomy reconstructed from cone-beam computed tomography (CT) and optical micro-slicing (*11*). In this framework, CWT-Auris generates each virtual patient together with its sealed cellular ground truth. Next, the CWT probe’s engine simulates acoustic stimulation of that virtual ear and computes the ear-canal pressure, particle velocity, wideband tympanometry, and electrocochleography that the physical probe would record, incorporating the measured noise of its sensors. Finally, the CWT Reader Engine receives only these recordings, reconstructs the cochlea blind, and each reconstruction is scored against the sealed truth.

**Fig. 5.**
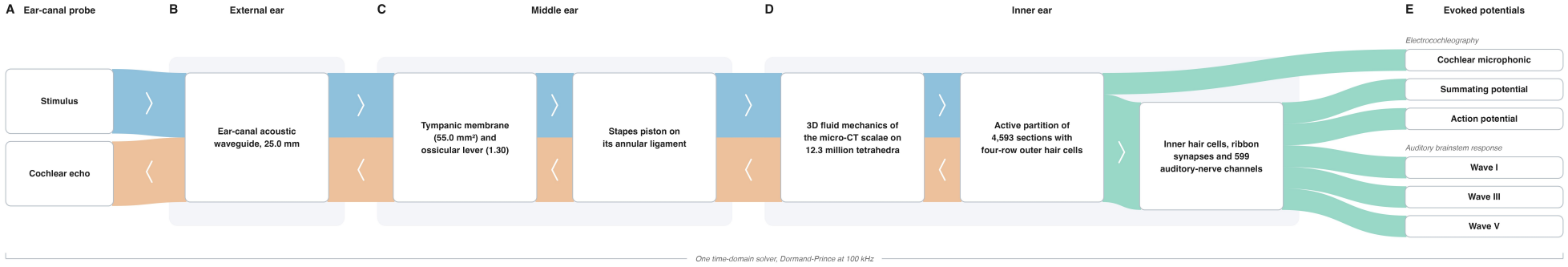
Architecture of the anatomically authentic digital twin of the complete human auditory apparatus. Sankey diagram. **(A)** The virtual ear-canal probe delivers the stimulus and records the cochlear echo. **(B)** External ear: a 25.0 mm ear-canal waveguide carrying forward stimulus and backward echo separately. **(C)** Middle ear: a two-port tympano-ossicular network from human middle-ear literature norms (benchmarked against ASTM F2504), with a 55.0 mm² tympanic membrane, an ossicular lever ratio of 1.30 and a stapes piston on its annular ligament (footplate 1.747 to 3.574 mm²). **(D)** Inner ear: scala tympani and scala vestibuli from human cone-beam CT and optical micro-slicing (OpenEar), joined at the helicotrema on 12.3 million tetrahedra (production grid) and solved as potential flow with Stokes wall shear; an active partition of 4,593 sections (2,635 to 3,063 in the trial builds) with the human four-row outer-hair-cell architecture (400 per millimeter), Zweig delayed-stiffness feedback, 19.9 to 46.1 dB of cochlear gain (0.25 to 8 kHz) and micromechanical roughness returning a coherent echo; Altoè-Verhulst inner hair cells, BEZ2018 ribbon synapses and 599 characteristic-frequency channels of 19 auditory-nerve fibers each. **(E)** Evoked potentials of the same model: cochlear microphonic (outer-hair-cell bundle currents), summating potential (inner hair cells), action potential (ribbon synapses and auditory nerve) and auditory brainstem response waves I, III and V. Blue, forward sound; vermilion, backward cochlear echo; green, hair-cell and neural potentials; chevrons, direction of travel. One time-domain solver (Dormand-Prince at 100 kHz) integrates all stages. Ribbon width and node height count links and are not measured quantities.

Validating imaging and medical technologies against preclinical and computational benchmarks when direct human measurement is unattainable has strong historical and regulatory precedent. Early imaging modalities followed a comparable path prior to human deployment: OCT was first demonstrated on excised retina and artery (*1*), and CT reconstruction was benchmarked on a mathematical phantom (*12*). Extending this precedent into computational modeling, models recognized by the US Food and Drug Administration (FDA) span cardiac pacing, closed-loop diabetes controllers, digital breast tomosynthesis, coronary fractional flow reserve computed from CT angiography, and cardiac digital twins for ventricular tachycardia ablation (*13–19*); similarly, anatomical models reconstructed from MRI of healthy volunteers have been used in more than 200 regulatory submissions, including evaluations of implant safety during MRI (*20, 21*) (Table S1). Across these domains, regulatory agencies accept computational evidence of this class where human experimentation is physically or ethically unattainable (*14, 22*): in place of animal testing and as the evidence base for an Investigational Device Exemption (*15, 16*), as the primary safety evidence for approval (*14*), and as a virtual imaging trial that reproduced the outcome of a multicenter human trial (*13*) (Table S1).

Operating within this established validation paradigm, we validated CWT through a blinded virtual clinical trial (Fig. 6) on a virtual patient cohort of 17,768 virtual ears in development, pilot, sensitivity and sealed benchmark cohorts, generated by CWT-Auris from cone-beam CT and optical micro-slicing of six human temporal bones and checked on CT scans of 27 further temporal bones (*11, 23, 24*).

**Fig. 6.**
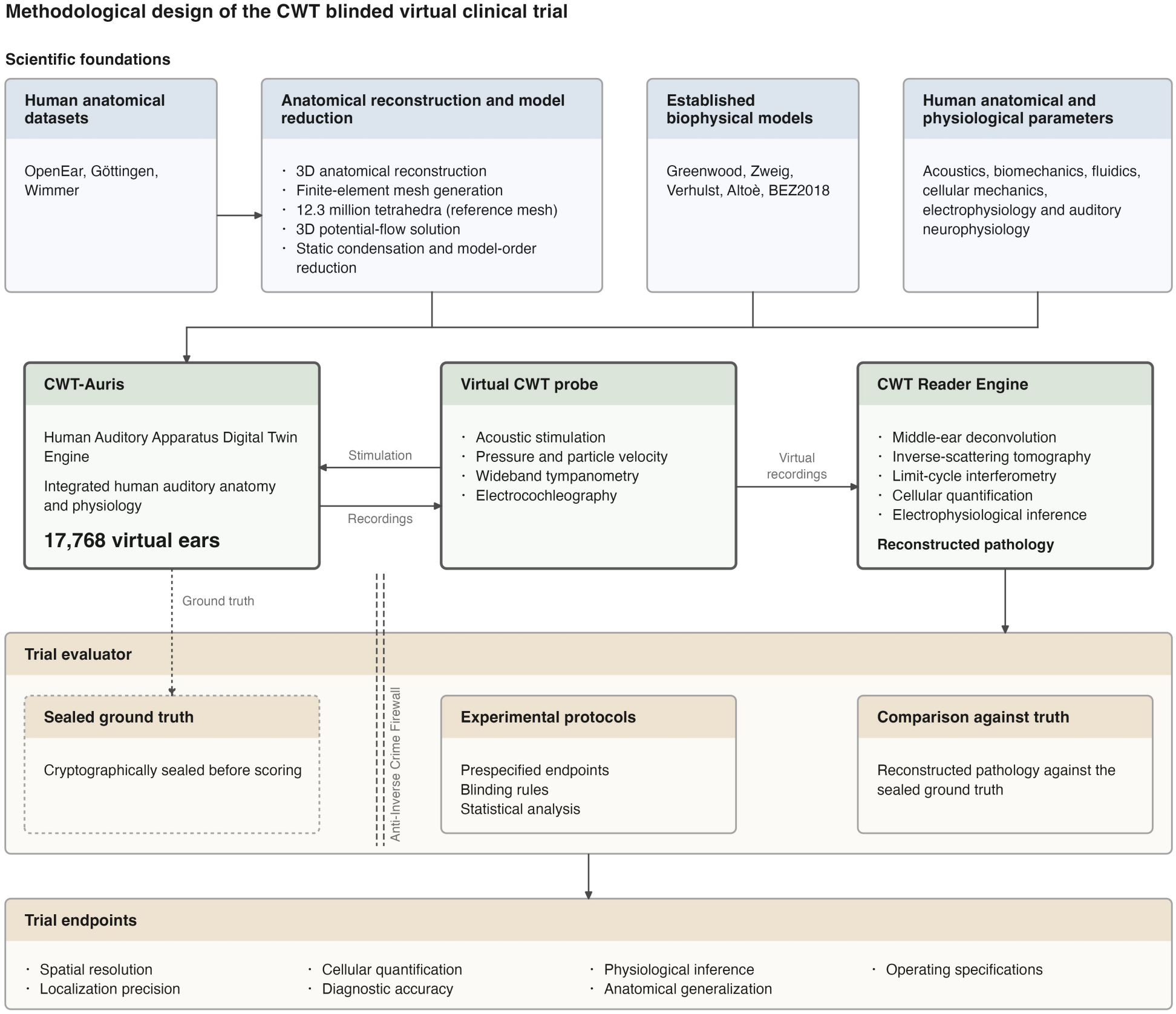
Methodological design of the CWT blinded virtual clinical trial. Human anatomical datasets and established biophysical models provide the scientific foundations of CWT-Auris. The virtual CWT probe acquires recordings from 17,768 virtual ears in development, pilot, sensitivity and sealed benchmark cohorts; on the sealed benchmarks, the CWT Reader Engine reconstructs them independently of the sealed ground truth. The trial evaluator compares the reconstructions against ground truth according to prespecified experimental protocols and endpoints.

Across this cohort, we establish the physical principles, spatial resolving power, cellular quantification capabilities, and clinical operating conditions of Cochlear Wavefield Tomography for its translation into living human ears. Together, these findings demonstrate in silico a modality that maps the cellular structure and function of the human organ of Corti non-invasively and in situ.

## RESULTS

### R1. Cochlear Wavefield Tomography

CWT inverts five ear-canal observables through five biophysical mechanisms (Fig. 7D): the phase dispersion and arrival time of the backscattered wavefield localize lesions along the cochlear duct; its compression slope grades outer-hair-cell viability; subtraction of the outer-hair-cell contribution from the electrocochleographic potentials isolates inner-hair-cell and synaptic loss; inversion of the tympano-ossicular transfer matrix removes the conductive pathway; and CWT tracks spontaneous cochlear tones for lesion-edge shifts and perilymph fluid properties.

**Fig. 7.**
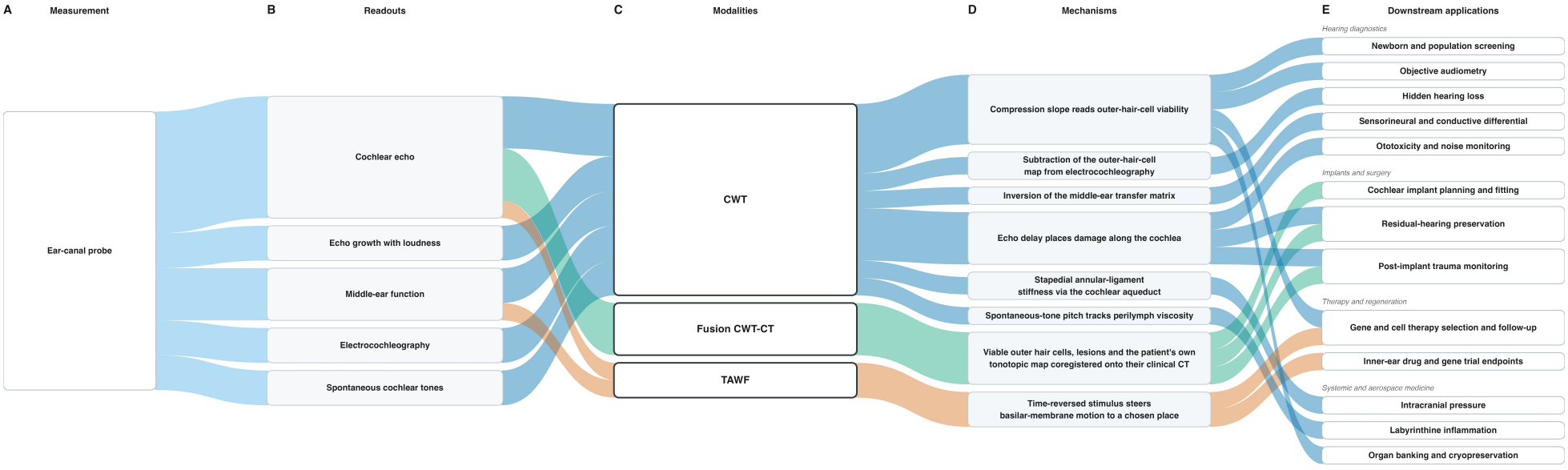
Architecture of Cochlear Wavefield Tomography from core physical measurements to downstream clinical disciplines. Sankey diagram; quantities are results of the virtual clinical trial. **(A)** One virtual ear-canal probe records sound pressure and particle velocity across a level ladder and a pressure sweep, with electrocochleography. **(B)** Five readouts: the cochlear echo, echo growth with loudness (active hair cells compress the echo, median 0.100 dB/dB and at most 0.190; a linear cochlea gives 1.000, and a passive one is separated by its echo level), middle-ear function from pressure-sweep tympanometry, hair-cell and auditory-nerve potentials, and spontaneous cochlear tones. **(C)** Three modalities built on them: CWT (tomography, cytometry and objective audiometry), Fusion CWT-CT (lesions, surviving cells and tonotopy on clinical CT within 0.11 to 0.24 mm) and Targeted Acoustic Wavefield Focusing (TAWF; basilar-membrane motion focused on a 0.33 mm spot). **(D)** The mechanism carrying each modality to its applications: the compression slope reads outer-hair-cell viability; the outer-hair-cell map subtracted from electrocochleography isolates inner-hair-cell and synaptic loss; the inverted middle-ear transfer matrix, plane-fitted, separates conductive causes, effusion rheology and third windows from sensory loss; echo delay places damage; intracranial pressure stiffens the stapedial annular ligament through the cochlear aqueduct; spontaneous-tone pitch tracks perilymph viscosity; viable outer hair cells, lesions and tonotopy are coregistered onto the patient’s own CT; and a time-reversed stimulus steers basilar-membrane motion to a chosen place. **(E)** Applications grouped by clinical domain. Ribbon color follows the modality; ribbon width and node height count links and are not measured quantities.

#### R1.1 In situ spatial tomography and super-resolution boundary localization

Cochlear Wavefield Tomography resolves the spatial architecture of the organ of Corti directly from ear-canal recordings, establishing an in situ two-point resolution of 0.30 mm and localizing isolated cellular lesions to a median 3 to 7 µm within the patient’s anatomy and 24 to 48 µm across unseen donor temporal bones (Fig. 1).

The living organ of Corti is an anisotropic, disordered acoustic metamaterial (*25*): the sub-wavelength roughness of the sensory epithelium (*26*) scatters the traveling wave (*27, 28*), prestin-driven outer hair cells pump energy into this disordered lattice, and the irregularity of the sensory epithelium is what the probe images. A lesion also removes the amplification that carries the traveling wave through it, so its echo saturates far below the first-order (Born) prediction; CWT therefore solves each lesion’s scattering exactly through a low-rank Woodbury identity on the fluid-coupled partition (Methods) and reconstructs the active sensory partition from 8 to 28 mm along its length directly from the ear canal (Fig. 1 and fig. S1).

The theoretical two-point resolution, computed at 35 dB sound pressure level (SPL), is 55 to 68 µm in the middle turn, 120 to 149 µm at the base and 139 to 174 µm at the apex (Tables S2, S3 and S4). The achieved resolution was measured once on a sealed bank of 480 ears, 40 ears on each of 12 builds of the six donor cochleae, every ear with its intact twin, recorded at 25 dB SPL with a broadband chirp and an apex-band chirp (214 to 764 Hz) and read 9,572 times (fig. S2). The exact-scattering reconstruction separates two middle-turn lesions 0.30 mm apart in 16 of 18 reads after 4 s and 18 of 18 after 64 s, and with the apex-band chirp two apical lesions 0.30 mm apart in 13 of 14 after 64 s; back-projection on the same recordings separated none of the lesion pairs. As super-resolution localization microscopy places an isolated fluorophore far beneath its diffraction limit (*29*), CWT places an isolated lesion far beneath its two-point limit: to a median 3 µm after 64 s and 7 µm after 4 s in the middle turn (5 µm at the apex) with each build’s own operator read against its matched intact twin, a known-anatomy upper bound, and to 24 to 48 µm when the ear is read through DELTA’s operator without refitting, where lesion pairs separate at 0.50 mm in all six readable cases (6 of 12 ears drawn). Lesion half-widths are estimated to within 1 to 5 µm and lesion depth to within 0.01 to 0.03 of the fractional loss (Table 1; Table S5). No false lesion appeared in 96 intact-ear middle-turn reads or in 88 intact-ear reads across anatomies, and focal lesions with 0.4 mm Gaussian or 0.5 mm flat-top edges are detected in 72 of 72 and 65 of 65 ears. Inside a 1.0 mm dead zone of 90 percent loss, the exact reader resolves a surviving sensory bridge down to 31 µm.

**Table 1.** Spatial imaging capabilities of Cochlear Wavefield Tomography. Theoretical resolution is the information bound of the probe; achieved resolution and localization are measured on sealed banks under matched or cross-anatomy conditions. The complete metrics, with the back-projection comparator and the Cramér-Rao bounds, are given in Table S5.

| **Capability** | **Condition** | **Performance** |
|---|---|---|
| **Theoretical two-point resolution** | Information bound at 4 s, 35 dB SPL, 12 OpenEar builds | 55 to 68 µm in the middle turn (39 to 48 µm at 64 s); 120 to 149 µm at the base; 139 to 174 µm at the apex |
| **Achieved two-point resolution** | Sealed bank of 480 ears, each build's own anatomical model (matched anatomy) | Pairs 0.30 mm apart separated in 16 of 18 middle-turn reads after 4 s and 18 of 18 after 64 s; apical pairs 0.30 mm apart in 13 of 14 after 64 s |
|  | Through another donor's anatomy, without retraining (cross-anatomy) | Pairs 0.50 mm apart separated in 6 of 6 readable middle-turn cases (6 of 12 ears drawn) at 4 and 64 s |
| **Single-lesion localization** | Matched anatomy, read against the matched intact twin | Median 3 µm after 64 s and 7 µm after 4 s in the middle turn; 5 µm at the apex after 64 s |
|  | Cross-anatomy, without retraining | Median 24 µm after 64 s and 48 µm after 4 s |
| **Lesion boundary precision** | Matched anatomy, sealed bank | Half-width within 1 to 5 µm and depth within 0.01 to 0.03 of the fractional loss in the middle turn; half-width 7 µm at the apex |
| **Interferometric lesion-edge tracking** | Limit-cycle tone of a ringing lesion, ear held between visits | 0.75 to 0.83 Hz per µm of edge shift at 9 mm and 0.35 to 0.37 Hz per µm at 15 mm; read to 0.004 µm (9 mm) and 0.001 µm (15 mm) of equivalent shift in 4 s under probe noise |

Steep, narrow lesion edges, predominantly in the basal turn, drive coherent standing-wave limit cycles that open a second localization channel: the frequency of the spontaneous tone tracks the lesion edge at −0.75 to −0.83 Hz/µm at 9 mm and −0.35 to −0.37 Hz/µm at 15 mm, and passive listening scaled to each ear’s CT cochlear duct length places 129 of 149 ringing lesions within 100 µm (median 23.9 µm; read post hoc on opened banks). Combining the mechanisms, a dispatcher that routes ringing ears to acoustic listening and first visits to tone erasure ahead of exact scattering reads 127 of 190 sealed cross-model ears correctly (66.8 percent) against 43 of 190 (22.6 percent) for exact scattering alone.

Spatial information enters the read from two sources (fig. S3 and fig. S4). Place along the duct comes from the echo itself: each frequency’s coherent reflection returns from its own tonotopic place, so echo frequency and group delay index position along the basilar membrane, with the Greenwood map as the nominal prior that the measured phase-velocity perturbations personalize (R1.6). Absolute millimeters and three-dimensional coordinates come from the anatomy supplied to the CWT Reader Engine, which maps arc length to *x*, *y*, *z* on the anatomy’s basilar-membrane centerline (Supplementary Materials).

Acquisition time is set by the adaptive micro-burst loop, which completes an ear in 3 to 4 s and finds 20 of 21 lesions with 0 false detections (fig. S5; Table S3).

#### R1.2 Non-invasive cellular cytometry and direct sensory cell quantification

CWT leverages the power-law compressive saturation of living prestin electromechanics (*30*): the echo grows at 0.100 dB/dB in active ears against 1.000 dB/dB in linear ones across 240 ears with no overlap, and a passive cochlea is separated by its echo level. Grounding the cytometry integral in a density of 400 outer hair cells per mm (*31, 32*), CWT counts outer hair cells blind to within 5 to 10 percent in the middle turn on the sealed motor census (best reader for each lesion kind, selected on the census scores: mild zones, slopes and narrow lesions) and, on the sealed scorecard of the reference anatomy (DELTA; Benchmark 3), to within 9 to 14 percent for narrow focal lesions and 22 to 25 percent for paired lesions, with all 24 intact visits in each region read as intact. Together with lesion placement to 3 to 7 µm (R1.1), the census demarcates the boundary between viable sensory epithelium and complete cell loss, a cytometric criterion for electric-acoustic stimulation and hearing-preservation candidacy that requires no behavioral response.

Fusing the CWT outer-hair-cell map with electrocochleography (ECochG) solves the electrode transfer function and converts relative voltage ratios into inner-hair-cell and synaptic survival fractions. With the true outer-hair-cell map and patient-matched anatomy, inner hair cells are counted to within 4 percent (2.5 to 4.2 cells) by near-field round-window ECochG without recording noise, and to a median 3.9 cells at the round window and 5.5 cells at the ear canal after 4,000 sweeps at 5 µV single-sweep noise.

Absolute cytometry operates under patient-matched normalization, through an individual anatomical model or an intra-individual baseline: against each ear’s own baseline, serial outer-hair-cell counting transfers across all six specimens to within 20 to 39 percent. With 5 µV single-sweep noise, 4,000-sweep averaging counts inner hair cells to a median 3.9 cells per lesion at the round window and 5.5 cells at an ear-canal electrode. In the same census, intact ears read at a median 113 to 117 cells lost at the round window and 26 to 49 at the ear canal, and the fitted zone solver reads them at a median 0 (development ears on DELTA; Supplementary Text). Multi-sweep averaging with matched anatomical or baseline normalization is therefore the operating specification for quantitative inner-hair-cell cytometry.

#### R1.3 Resolution of the sensorineural tetrad and objective physical audiogram

CWT breaks the classical diagnostic degeneracy of sensorineural hearing loss, in which structurally different states yield the same audiogram, and independently isolates outer-hair-cell motor survival, inner-hair-cell population counts, ribbon synaptopathy and metabolic strial exhaustion (Fig. 7). It does so on three axes: the compression ladder (35 to 65 dB SPL) separates active motors from passive tissue, the static-pressure sweep separates eardrum change from cochlear change (R1.4), and electrocochleography fused with the outer-hair-cell map separates outer-hair-cell, inner-hair-cell and synaptic loss. Each deficit leaves its own signature: outer-hair-cell (OHC) motor loss extinguishes backward traveling-wave reflections while bundle displacement currents sustain the cochlear microphonic; losing half the inner hair cells halves the summating potential while the microphonic stays within 0.4 dB; and losing half the synaptic ribbons, in the model, halves the action potential while hair-cell potentials stay unchanged. Across the phenotype grid, lost cells are identified in 96 of 108 cases and global strial loss in 8 of 12 (fig. S6 and fig. S7); against the ear’s own baseline the strial factor is recovered to a median 0.004 on two held-out anatomies, and longitudinal confirmation across two visits serves as the criterion for strial decline. In a post hoc analysis with the discriminant fitted on DELTA and scored on GAMMA and ZETA, round-window electrocochleography paired with CWT separates metabolic strial decline from outer-hair-cell loss in 377 of 400 (94.3 percent) strial and 368 of 400 (92.0 percent) outer-hair-cell cases (374 and 372 of 400 with round-window and ear-canal electrodes combined; 264 and 265 of 400 at a single visit with the ear-canal electrode alone). Beyond the tetrad, from the acoustic probe alone, under probe re-seating of up to 1.5 mm and probe noise, a rule fixed on DELTA identifies the stapedial pre-load signature of endolymphatic hydrops in 600 of 600 development evaluations across the five other anatomies and separates severe from mild hydrops by the late cochlear echo in 2,400 of 2,400 paired comparisons across all six specimens. Synapse-loss zones are mapped place by place with a round-window tone-burst sweep, which finds 90 percent of 2 mm zones in the base and 67 percent in the middle turn at a median place error of 0.24 mm. The two-pulse phase-cycled echo tells a mechanical coupling change apart from genuine cell loss in 93.3 percent of 30 sealed ears, calling none of the coupling ears cell loss.

Paired-pulse phase-cycled spectroscopy isolates nonlinear rephasing cochlear echoes near twice the pulse spacing and opens two-dimensional cochlear spectroscopy: cross-peaks carry the emission frequency, and a coupling change at the 1 kHz place moves only the 1 kHz echo, leaving the 2 kHz diagonal and cross pair unchanged. The two-place interaction map read from the ear canal registers local stiffness steps of ×1.2 and ×0.8 over 0.5 mm, and acoustic sources at the vestibule are heard from the ear canal from 0.5 to 4 kHz.

CWT computes model auditory-nerve thresholds (20 spikes per second) directly from 3D cytometric damage profiles of 16 held-back middle-turn lesions on the reference anatomy with a median error of 2.6 dB end to end (1.8 dB from the true cellular map), and in 15 of 16 ears the true audiogram falls inside the predicted band at every frequency (Fig. 2), delivering objective threshold estimates in patients unable to provide behavioral responses.

#### R1.4 Tympano-ossicular deconvolution and conductive pathology stratification

To render the cochlea acoustically transparent behind conductive middle-ear barriers, CWT measures the tympano-ossicular transfer matrix all-acoustically with a two-pass wideband tympanometric sweep of static pressure and inverts it (**T**_ME_^−1^), deconvolving the ear-canal recordings to stapes boundary conditions before the spatial reconstruction (Table S6); the Supplementary Text gives its independent optical validation. At ambient pressure the CWT probe alone leaves the transfer matrix underdetermined, and the static-pressure sweep supplies the missing information.

On 1,072 sealed compound ears, the joint readout assigned the correct diagnostic class in 882 (82.3 percent, probe-alone route) and flagged an altered middle ear as conductive in 968 of 1,000 cases with zero false flags across 72 normal ears, separating stapedial fixation from eardrum stiffening for pre-surgical planning. Deconvolution recovers the cochlea behind a pathological middle ear, reducing the root-mean-square (rms) cochlear impedance error behind a stiff ligament from 93 percent to 0.3 percent in 14 development ears with umbo laser Doppler vibrometry. Within conductive attenuation below 20 dB, two-pass equalization keeps cochlear tomography in operation (39 to 43 of 48 lesions detected behind normal and stiffened middle ears), whereas at 20 dB or more detection follows the attenuation depth, which specifies middle-ear treatment or effusion clearance before cochlear mapping (Supplementary Text). Re-read post hoc with the tympanic reference plane fitted jointly from the acoustic inversion misfit, the same 1,072 ears give, from the probe alone, 969 of 1,000 altered middle ears flagged as conductive (all 31 misses at the mildest, twofold ligament stiffening) and 0 of 72 normal ears, the exact conductive mechanism (effusion, stapedial fixation or tympanic stiffening) in 962 of 1,000 (96.2 percent), effusion in 431 of 432 ears with 0 of 640 false calls, the effusion attenuation grade (10, 20 and 30 dB) in 431 of 432, and the fixation grade within one step in 229 of 232 ears on the five other specimens (166 of 232 exact). With the cochlear read deferred behind a flagged middle ear (805 of 894 lesioned ears), 164 of 166 intact cochleae (98.8 percent) behind middle-ear pathology receive no lesion report.

On a sealed bank of 130 ears on the five held-out specimens (ALPHA, EPSILON, ETA, GAMMA and ZETA), in which retrotympanic fluid mass (×5 to ×45) and viscoelastic damping (×2 to ×45) vary independently, the probe-alone reader frozen on DELTA’s development bank recovers fluid mass within 25 percent of truth in 90 of 90 effusion ears (Spearman ρ = 0.943) and damping within 25 percent in 82 of 90 (60 of 60 at tenfold damping or more; ρ = 0.943; cross-parameter ρ = −0.143 and −0.042), separates low- from high-damping effusions in 30 of 30 and 30 of 30 ears, and calls effusion in 0 of 40 ears without it. Against the ear’s own baseline recording, the early response (0 to 3 ms), which changes by 0.57 to 0.61 of its norm with a third mobile window and by at most 0.21 with threefold stapedial fixation, combined with a 9 to 17 dB fall of the mid-band cochlear reflection detects third-window defects of 0.5 and 2.0 mm²: with the rule fixed on DELTA (40 of 40 window ears in development), held-out ZETA read once in 4 s acquisitions gives 20 of 20 window ears up to 1.83 times the probe noise floor (19 of 20 at three times), 0 of 140 otosclerotic, sensorineural and intact ears called window at every noise level, and the order of the two window areas in 10 of 10. The registered level-only rules and a single-visit rule did not separate windows (the single-visit rule called window in 96 of 140 non-window ears on ZETA).

#### R1.5 Diagnostic superiority over otoacoustic screening and early pathology detection

Across 2,581 ears from 29 human temporal bones scored against cellular truth, CWT demonstrated marked diagnostic superiority over conventional otoacoustic emission (OAE) screening (area under the receiver operating characteristic curve [AUC] 0.888 against 0.765 for transient-evoked OAEs [TEOAE] and 0.828 for distortion-product OAEs [DPOAE]), capturing 49.5 percent of pre-audiometric lesioned ears missed by standard audiometry (Table S7).

CWT is a spatial imaging modality, and its comparison with OAEs begins with localization: it achieves a localization receiver operating characteristic of 0.908 across unseen generated cochleae (TEOAE 0.815, DPOAE 0.858). Scored against the lesions themselves, with the same ears, readers and ratings of the 2,928-ear sealed multi-reader multi-case trial, CWT detects cochlear damage at an AUC of 0.871, against 0.777 for DPOAE and 0.719 for TEOAE; the 20 dB audiometric reference labels 55 percent of these damaged ears as healthy. Across 1,080 blind ears, CWT achieves an AUC of 0.925 compared with 0.549 for transient-evoked otoacoustic emissions (difference 0.376, 95 percent confidence interval 0.336 to 0.414), with 87.4 percent sensitivity versus 14.3 percent. In pre-audiometric outer-hair-cell damage, the lesioned ears whose audiogram stays under 20 dB (923 of 1,740 on the 29 bones), CWT flagged 49.5 percent, against 17.4 percent for TEOAE and 34.1 percent for DPOAE.

Across 150 virtual ears and 150 sham ears, a 2.0 percent diffuse reduction in outer-hair-cell gain shifted the backscattered spectrum by −5.97 dB, and a 2 percent diffuse loss was detected in every ear with the mid-band chirp at 45 to 55 dB SPL (50 of 150 with the broadband chirp at the CWT probe noise floor), while a 1 mm, 70 percent lesion (about 2 percent of all outer hair cells) shifted auditory brainstem wave V by 3.09 percent (up to 3.93 percent across places); the first 10 percent of outer-hair-cell loss costs up to 23.5 dB of sensitivity.

The session instrument specifies an absorbing or damped probe tip with read-side canal-area correction from paired pressure and velocity, and with one probe seating per visit CWT reaches an AUC of 0.877 in a one-seating session added after registration of the 29-bone trial (0.505 in the registered session, with every recording seated anew). With an absorbing probe, acoustic wavefield inversion holds under the physiological perturbations of Table S8: behind 75 percent cerumen occlusion and soft canal walls CWT detected 134 to 136 of 139 outer-hair-cell lesions at normal probe seating and 127 to 129 with the probe at 17 mm, under cardiac pulsation and breathing 34 to 35 of 36, and under patient motion and speech 80.0 percent, matching static seating (Supplementary Text).

#### R1.6 Patient-specific three-dimensional tonotopy across human geometries

The CWT Reader Engine was derived and locked on a single temporal bone (DELTA) and evaluated blind on five unseen held-out human donor anatomies (ALPHA, GAMMA, EPSILON, ZETA and ETA) across 380 held-out anatomical ears and 440 cross-model reads. Across these morphologies (*33, 34*) (duct lengths 29.50 to 33.58 mm), with the reader fixed on the reference anatomy and an automated per-ear calibration of the healthy norms (level-ladder normalization and tonotopic place stretch), CWT places outer-hair-cell lesions at a characteristic frequency error of 0.079 octave. Read by both locked readers on the same 400 ears of the five held-out specimens, per-ear adaptation cut false detections by 81 percent, from 682 to 132, while detecting 302 of 420 lesions against 344 of 420 for the unadapted reader.

CWT refines the population Greenwood map, whose static place-pitch assumptions drive frequency-to-place mismatch in cochlear-implant recipients (*35–39*), into a patient-specific calibration: it uses the Greenwood place map as a nominal prior and measures local traveling-wave phase-velocity perturbations from ear-canal phase delays, extracting patient-specific deviations in tonotopic duct length and dispersion. The click-to-peak arrival time of the coherent backscatter rises with place from 0.43 ms at 8 mm to 12.21 ms at 28 mm, and the model’s delays are calibrated against human recordings in the first-in-human feasibility study.

Two independent human temporal-bone datasets, from different laboratories and imaging modalities, served for external verification: a synchrotron-imaged cochlea from Göttingen (H02) (*23*), on which the engine’s basilar-membrane midline lay a median 61 to 97 µm from the synchrotron landmarks and its partition strip was 41 to 56 percent narrower than the membrane, and 23 temporal bones with paired clinical CT and micro-CT (*24*), on 22 of which the basilar-membrane length derived from clinical CT agreed with micro-CT to a median 0.25 mm (0.8 percent). From the acoustic wavefield, duct length is estimated to 1.55 mm from a single ear and 0.33 mm pooled over the 29 virtual ears of one bone; fused with clinical CT, it reaches a median error of 0.225 mm on 21 bones, below CT alone (0.268 mm) and the sound alone (0.332 mm), and noise-free ECochG fitting selects the correct individual anatomy in 25 of 25 ears (fig. S8). Every lesion then receives its *x*, *y*, *z* coordinate on the three-dimensional cochlear anatomy (Supplementary Materials).

### R2. Non-invasive intracranial pressure telemetry and labyrinthine fluid characterization

The acoustic wavefield extends beyond sensory mapping to continuous, radiation-free systemic monitoring through two mechanisms (fig. S9; Fig. 7D): the frequency of spontaneous limit-cycle oscillations tracks perilymph properties, and intracranial pressure, transmitted through the cochlear aqueduct, alters the stiffness of the stapedial annular ligament, which the tympano-ossicular transfer function resolves.

Sharp lesions drive the partition into self-sustained limit cycles (R1.1), and the same spontaneous tone resolves 0.19 percent changes in perilymph viscosity from 1 s of simulated recording; perilymph density shifts the oscillator 31-fold more strongly (−1.56 Hz per 1 percent, resolving 0.0061 percent of density), so one line reads density and viscosity together. The readout follows a stable spontaneous line, offered in the model on all 30 bones, so in patients it applies to ears with a stable spontaneous otoacoustic emission, read serially within one ear.

CWT resolves stapedial annular-ligament stiffening decoupled from eardrum compliance. Across 100 virtual crew members read blind in both ears on five temporal-bone anatomies, with the readers frozen on DELTA, tilt-calibrated stapedial wavefield tracking recovers intracranial pressure changes to a mean absolute error of 1.49 mmHg (bias −0.87 mmHg, 95 percent limits of agreement −9.54 to +7.81 mmHg). The acoustic readout detects the Earth day-night hydrostatic cycle in 97.0 percent of persons at a 5 percent false-flag rate and a sustained 3.0 mmHg rise in 89 percent of persons by flight day 7. These engine values are the upper bound of the stiff, incompressible round-window model; beside them, the three-dimensional anchor (20 drawn cases, with the round window compliant and sharing the perilymph load) reads a mean absolute error of 3.78 mmHg (limits of agreement −9.2 to +9.4 mmHg, about ±9 mmHg) (fig. S9; Supplementary Text). On the development arm on the sealed crew’s anatomies, reading the left and right ears apart and averaging them narrows the error to 0.53 mmHg. In a post hoc read of 56 virtual patients on 14 temporal bones by a frozen reader (60 s acquisitions), dual-gate pulse verification (surrogate gating against beat-shifted recordings and a three-template residual within the probe noise floor) detects a 1 percent cardiac-locked stapedial stiffness modulation in 92.9 percent of subjects, unchanged under tenfold somatic motion noise, and a 0.005 intracochlear gain modulation in 100 percent (0.002 in 92.9 percent), attributing the stiffness pulse to the stapes in 87.5 to 92.9 percent and the gain pulse to the cochlea in 100 percent, with 0 of 56 false pulse detections in each of five non-pulsing controls (quiescent baseline, heartbeat-locked somatic noise, irregular rhythm, respiration, and respiration with somatic noise).

### R3. Fusion CWT-CT surgical navigation and targeted wavefield focus

Fusion CWT-CT integrates non-invasive functional wavefield coordinates directly into clinical CT voxel spaces within a 0.11 to 0.24 mm coordinate budget, providing contact-by-contact surgical verification for hearing preservation and customized neuroprosthetic fitting (fig. S10). The same inverted wavefield yields two further capabilities (Fig. 7C): Fusion CWT-CT coregisters viable outer hair cells, lesions and the individual tonotopic map onto clinical CT, and Targeted Acoustic Wavefield Focusing (TAWF) time-reverses the forward operator to focus basilar-membrane motion on a selected cochlear location.

Across 22 paired clinical CT and micro-CT human temporal bones (*24*), clinical CT matched micro-CT with a median Dice coefficient of 0.944 and placed basal-turn diameter A within a median 0.071 mm, so CWT carries single lesions onto clinical CT within a coordinate budget of 0.11 to 0.24 mm when the duct length is measured on CT (0.39 to 1.86 mm when it is estimated from diameter A) (fig. S10), where a population place map misplaces 1 kHz by up to 2.81 mm. In TAWF, the stimulus computed from the impulse response of the target section placed the peak of basilar-membrane motion within 10 to 79 µm of each target on DELTA at 30 dB SPL (up to 100 µm across five anatomies) and exceeded the target velocity of an equal-energy chirp by 12.4 to 20.3 dB; at 50 dB SPL and equal peak pressure its basal spot was 2.8 times narrower than that of a pure tone, and a stimulus computed on one anatomy and played into two others landed within 80 µm of each target. Diagnostic and targeted acoustic stimulation preserve diffusion-driven drug transport: the focused motion left round-window solute transport diffusion-limited at 30 to 70 dB SPL, and apical uptake stayed within the registered twofold criterion up to 90 dB SPL continuous drive (Table S9; Table S10; Supplementary Text).

### R4. Cochlear physiology, biophysics, micromechanics and fluidics

#### Emergent convergence with human cochlear and tympanic physics

The forward model CWT-Auris, mechanically calibrated only to single-tone tuning and compression and to umbo and stapes velocity transfer, spontaneously reproduces four physiological phenomena it was never fitted to (Table 2). Narrow, sharp-edged outer-hair-cell lesions sound sustained tones after the stimulus ends (9 of 9 ears with 90% loss under noise; 63 of 63 recordings at 2.3 to 2.5 kHz and 23 to 29 dB SPL), while intact twins (0 of 14 recordings) and tapered 2 mm edges stay silent, and the tone tracks the lesion edge at −0.75 to −0.83 Hz/µm at 9 mm and −0.35 to −0.37 Hz/µm at 15 mm within a fixed ear, the standing-wave physics of spontaneous otoacoustic emissions (*40*); standard two-tone stimulation (65/55 dB SPL, f_2_/f_1_ = 1.22) of 72 intact ears on six geometries returns 2f_1_ − f_2_ distortion emissions at human clinical levels from 1 to 4 kHz (medians 2.2, 2.1 and 8.5 dB SPL, benchmarked against 1,267 human ears (*41*)) and below the normal fifth percentile at 8 kHz (−27.3 dB SPL). The reconstructed eardrum passes from piston-like motion below 432 Hz (<1° phase dispersion across 0.1 mm sites near the umbo) to complex spatial vibration between 0.7 and 1.5 kHz (11° at 846 Hz; 71° at 1,479 Hz), as human stroboscopic holography shows (*42, 43*), and across 240 simulated ears on six anatomies unadapted false detections scale inversely with stapes footplate area (3 at 3.57 mm² versus 98 at 1.75 mm²; Spearman ρ = −0.89, *P* = 0.033), the pressure-transformer physics of the middle ear (*44, 45*) that per-ear adaptation compensates.

**Table 2.** Emergent physiological phenomena of the CWT-Auris engine converging with independent experimental evidence. Four phenomena emerge from the same CWT-Auris physical model without being explicitly prescribed or targeted during calibration. The first three directly reproduce independently measured phenomena of human hearing; the fourth is an association consistent with established middle-ear physics. DPOAE, distortion-product otoacoustic emission.

| **Emergent phenomenon** | **What emerged** | **Independent experimental agreement** | **Strength** |
|---|---|---|---|
| **Spontaneous emissions reveal lesion boundaries** | Sustained tones after stimulation in 63 of 63 recordings from sharply lesioned ears and in 0 of 14 recordings from their intact twins; the tone tracks the lesion edge at 0.35 to 0.83 Hz per µm. | Reproduces cochlear standing-wave emissions (*40*) and their association with sharp hair-cell damage boundaries (*70*). | Direct reproduction of a phenomenon |
| **Human-level nonlinear distortion emerges spontaneously** | Clinical primaries (65/55 dB SPL) on 72 intact ears of six geometries return 2f<sub>1</sub> − f<sub>2</sub> emissions at human clinical levels from 1 to 4 kHz (medians 2.2, 2.1 and 8.5 dB SPL), with no distortion-specific calibration. | Reproduces clinical DPOAE levels measured in 1,267 human ears (*41*). | Direct reproduction in absolute level |
| **Human eardrum vibration modes emerge naturally** | The reconstructed eardrum moves as a piston below 432 Hz and vibrates in complex spatial patterns between 0.7 and 1.5 kHz (phase dispersion 11° at 846 Hz, 71° at 1,479 Hz), without prescribed modes. | Reproduces the transition from piston-like to complex vibration observed by human eardrum holography (*42, 43*). | Direct reproduction of the transition |
| **Individual anatomy predicts Reader Engine errors** | Across 240 ears on six anatomies, false detections fall with stapes footplate area (Spearman *ρ* = −0.89; 3 at 3.57 mm<sup>2</sup> against 98 at 1.75 mm<sup>2</sup>); per-ear adaptation reduces false detections by 81%. | Consistent with middle-ear pressure-transformer physics (*44, 45*). | Association consistent with theory |

## DISCUSSION

The organ of Corti, long considered inaccessible to in situ imaging, generates its own imaging signal. The human cochlea functions natively as a disordered acoustic metamaterial (*25*): the sub-wavelength roughness of the sensory epithelium (*26*) scatters the traveling wave, generating reflection-source otoacoustic emissions (*27, 28*). This intrinsic disorder constitutes a Bragg-scattering lattice (*46*) that spatially encodes the mechanical and functional state of the sensory partition. A perfectly smooth partition would generate no distributed reflection-source echo. Living outer hair cells energize this lattice through prestin, while pathology alters its scattering properties. Living cells set the amplitude and phase of each coherent micro-reflection. What conventional audiology measures as an emission, CWT decodes as spatial information.

Each tomographic modality began with a signal its field had discarded. Lauterbur turned the field gradient that nuclear magnetic resonance spectroscopy works to eliminate into position (*47*); Huang turned tissue backscatter into depth (*1*). CWT turns the retrograde cochlear echo, which clinical screening commonly reduces to a scalar pass or refer, into a spatial coordinate along the organ of Corti. Otoacoustic emissions measure the sound the ear returns; CWT reconstructs where it came from and constrains the biological state of the tissue that generated it.

The forward model that generates each virtual ear carries the integrated physiology of human hearing. CWT-Auris integrates temporal-bone anatomy, three-dimensional fluid mechanics, outer-hair-cell electromechanics and auditory neurophysiology in one solver. Mechanically calibrated only to single-tone tuning, compression and middle-ear velocity transfer, the model reproduces independently documented phenomena of human hearing to which it was never fitted (Fig. 5; Table 3; R4; Table 2). Sharply bounded outer-hair-cell lesions generate sustained tones whose frequency follows the lesion edge, consistent with the standing-wave physics of spontaneous otoacoustic emissions (*40*). Intact ears return distortion-product emissions at human clinical levels (*41*); the eardrum transitions from piston-like to complex spatial vibration over the frequencies where human stroboscopic holography documents the same transition (*42, 43*); and false detections vary with stapes footplate area, consistent with the pressure-transformer physics of the middle ear (*44, 45*). The spontaneous tone of a sharply bounded lesion thus emerges from the coupled physiology of the model and provides an additional diagnostic channel when boundary oscillations preclude static scattering inversion.

**Table 3.**
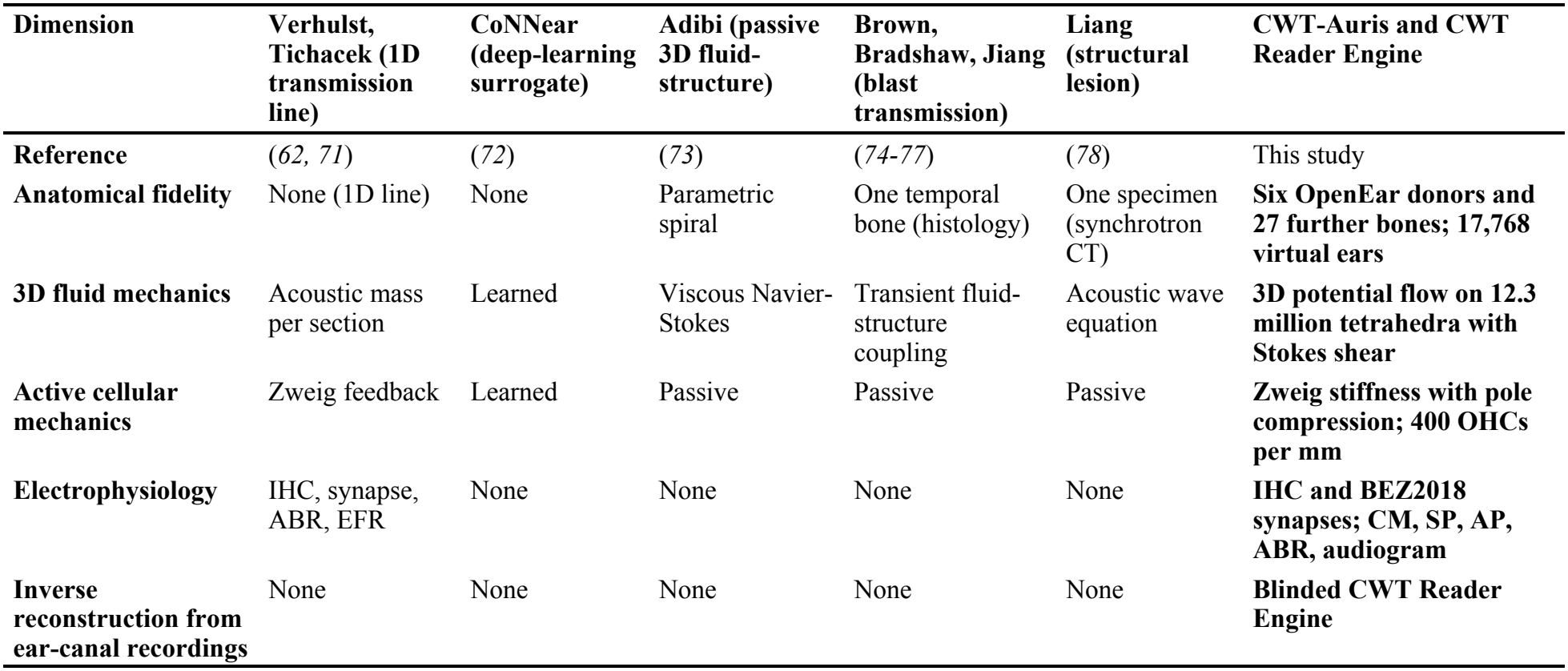
Architecture of computational models of the human ear compared with CWT-Auris. The full comparison of tissue sources, middle ear, solvers, verification and pathology scope is given in Table S18. ABR, auditory brainstem response; AP, action potential; CM, cochlear microphonic; EFR, envelope following response; IHC, inner hair cell; OHC, outer hair cell; SP, summating potential.

| **Dimension** | **Verhulst, Tichacek (1D transmission line)** | **CoNNear (deep-learning surrogate)** | **Adibi (passive 3D fluid-structure)** | **Brown, Bradshaw, Jiang (blast transmission)** | **Liang (structural lesion)** | **CWT-Auris and CWT Reader Engine** |
|---|---|---|---|---|---|---|
| **Reference** | (*62, 71*) | (*72*) | (*73*) | (*74-77*) | (*78*) | This study |
| **Anatomical fidelity** | None (1D line) | None | Parametric spiral | One temporal bone (histology) | One specimen (synchrotron CT) | **Six OpenEar donors and 27 further bones; 17,768 virtual ears** |
| **3D fluid mechanics** | Acoustic mass per section | Learned | Viscous Navier-Stokes | Transient fluid-structure coupling | Acoustic wave equation | **3D potential flow on 12.3 million tetrahedra with Stokes shear** |
| **Active cellular mechanics** | Zweig feedback | Learned | Passive | Passive | Passive | **Zweig stiffness with pole compression; 400 OHCs per mm** |
| **Electrophysiology** | IHC, synapse, ABR, EFR | None | None | None | None | **IHC and BEZ2018 synapses; CM, SP, AP, ABR, audiogram** |
| **Inverse reconstruction from ear-canal recordings** | None | None | None | None | None | **Blinded CWT Reader Engine** |

The dependence of boundary oscillation on cochlear tuning makes physiological calibration particularly important. Bringing the tuning to human experimental values (uniform pole factor *k* = 0.94) lowers the tuning quality factor Q_ERB_ (characteristic frequency divided by equivalent rectangular bandwidth) from a range of 17.7 to 47.9 to a range of 12.7 to 19.0, against the measured human range of 12.7 to 23.7, and reduces the 4 kHz stimulus-frequency emission delay from 29.9 to 18.5 periods, against the measured human value of 18.4. Spontaneous boundary ringing declines to 10.8 percent of ears (52 of 480), leaving 89.2 percent directly accessible to static scattering inversion. Tomographic performance is preserved: lesions 0.30 mm apart separate on matched anatomy (8 of 8 reads at 64 s), and lesions 0.50 mm apart separate across unseen anatomies (10 of 10), with no false detections across 92 intact reads. Single-lesion localization reaches 3 µm on matched anatomy and 40 µm (4 s) and 32 µm (64 s) across unseen anatomies. Individual anatomy therefore governs the highest attainable localization precision, while reconstruction remains possible without an anatomically matched operator.

The acoustic contrast underlying this reconstruction has both active and passive mechanical origins. When outer hair cells die, the local active amplification that shapes coherent reflection is lost, changing the returning echo at the lesion place. The active mechanics that enable hearing also provide the physical contrast by which their loss can be localized. Where dead cells stiffen, the transition from compliant living tissue to stiff necrotic cells introduces a mechanical impedance discontinuity that acts as an acoustic reflector. Dead-cell stiffening increases coherent backscatter at the lesion boundary, consistent with experimental observations in animal models (*48*). Across the virtual experiments, this mechanism increased the lesion echo by 9.05 dB. Cochlear pathology therefore alters the imaging signal through both the loss of active cellular function and changes in the passive mechanical properties of the tissue.

Transforming these changes in backscatter into a spatial reconstruction requires overcoming a classical inverse problem. Previous attempts to infer continuous cochlear impedance from macroscopic wave measurements encountered extreme parameter sensitivity, with reverse spatial integration causing measurement errors to grow exponentially toward the stapes. CWT instead maps changes in wavefield reflection directly onto physical coordinates through a constrained generative forward model. Its exact-scattering inversion, formulated through a low-rank Woodbury identity on the three-dimensional fluid-coupled partition, bypasses first-order Born truncation (*49*) and accounts for multiple internal reflections (*50*). Three findings establish the consequences of this formulation. First, spatial reconstruction persists across different formulations of cochlear mechanics: a five-mode viscous plate in place of Zweig delayed stiffness in the inverter, a first-order Boltzmann law of hair-cell saturation and a nonlinear time-domain refinement each preserve lesion detection and localization. Second, individual cochlear geometry determines the attainable localization precision: single lesions are placed to 3 to 7 µm with the ear’s own anatomy in the operator, while cross-model error reflects anatomical mismatch. Third, explicit scattering physics resolves neighboring lesions: a model-free reader locates single lesions but separates no pair 0.50 mm apart after 4 s (4 of 6 after 64 s), whereas the Woodbury inversion separates all such pairs tested.

Clinical access to this cochlear scattering signal introduces a further physical requirement: separating the mechanical state of the cochlea from that of the middle ear. Both the outgoing stimulus and the returning echo traverse the tympano-ossicular chain, and conductive pathology alters their transmission. Middle-ear deconvolution makes the cochlea readable behind the eardrum. The clinical CWT probe derives the middle-ear operator all-acoustically through two-pass wideband tympanometry, incorporating middle-ear pressure and canal volume without optical access to the eardrum. In 14 development ears with umbo laser Doppler vibrometry, joint inversion lowered the rms cochlear impedance error behind a stiff ligament from 93.0 percent to 0.3 percent (R1.4; Table S6). Solving jointly for the tympanic reference plane from the acoustic inversion misfit turns this all-acoustic probe into a conductive differential that, on a post hoc re-read, classifies effusion, stapedial fixation and tympanic stiffening in 96.2 percent of ears, and on a sealed five-specimen bank quantifies retrotympanic fluid mass (90 of 90) and viscoelastic damping (82 of 90; ρ = 0.943) across unseen human anatomies without laser vibrometry. On the same boundary channel and against the ear’s own baseline, the early time-domain response (0 to 3 ms) together with mid-band reflection attenuation detects third-window defects of 0.5 and 2.0 mm² in 20 of 20 held-out ears with zero false calls across otosclerotic, sensorineural and intact ears.

CWT consequently addresses an anatomical and diagnostic gap between conventional radiology and audiology. CT and cone-beam CT resolve the bony labyrinth and surgical corridor (*4*), while 7 T MRI measures the cochlear nerve trunk, informing nerve atrophy in auditory neuropathy and cochlear implant planning (*5*). Otoacoustic emissions provide a functional index of cochlear amplification (*51*). None of these measurements supplies a spatial census of the surviving sensory cells within the cochlea. CWT reconstructs lesion location, extent, depth and outer-hair-cell survival from ear-canal recordings, and combines this reconstruction with electrical measurements to constrain inner-hair-cell and synaptic pathology that macroscopic nerve morphometry cannot resolve (Fig. 1 and fig. S1; Tables S7, S11 and S12).

The central biological distinction is between a surviving cell with impaired function and a missing cell: the former is a target for therapies that restore cellular function, whereas the latter requires replacement. Outer-hair-cell electromotility can be lost while mechanoelectrical transduction remains intact. With prestin disrupted, cochlear sensitivity falls by 40 to 60 dB while the cochlear microphonic remains relatively unimpaired (*52*). Human stem-cell patch-clamp electrophysiology likewise shows that hair-bundle mechanotransduction currents develop independently of lateral-wall prestin motor assembly (*10*). CWT therefore characterizes the sensory phenotype along four distinct biological dimensions: cell survival, motor competence, sensory transduction and synaptic connection.

Each dimension is constrained by a different combination of acoustic and electrical observables. Echo amplitude, phase and place constrain the spatial distribution of active gain loss. The compression slope constrains motor competence, rising from a median of 0.100 in the living model ear (at most 0.190 across 120 ears) toward 1.000 under linear growth; passive tissue also exhibits a slope of 1.000 but is distinguished by its echo level. The cochlear microphonic constrains sensory transduction through the bundle currents of surviving cells, the summating potential contributes to the estimation of inner-hair-cell survival, and the action potential constrains synaptic connection. These measurements distinguish the physical presence of a sensory cell from the individual physiological functions that it retains. Across unseen anatomies, pairing the acoustic wavefield with round-window electrocochleography separates metabolic strial decline from outer-hair-cell loss in 92.0 to 94.3 percent of cases, while the acoustic probe alone detects the stapedial pre-load of endolymphatic hydrops (600 of 600 in development) and grades severe against mild hydrops from the late cochlear echo (2,400 of 2,400).

Separating outer-hair-cell mechanics from neural function is particularly important for identifying inner-hair-cell loss and synaptopathy. Conventional pure-tone audiometry and brainstem evoked potentials do not uniquely identify these pathological substrates: a simulated 1 mm lesion with 70 percent outer-hair-cell loss alters click auditory brainstem response wave V amplitude by only 1.55 to 3.09 percent, while pure synaptopathy leaves cochlear mechanics intact (Table S7). CWT combines its outer-hair-cell map with electrocochleography (*37, 38*), constraining the outer-hair-cell contribution before estimating inner-hair-cell and synaptic deficits (R1.3; Table S13). This separation has a neuroanatomical basis: 90 to 95 percent of spiral ganglion neurons are Type I radial afferents dedicated to inner hair cells (*53*). In the virtual experiments, the fused acoustic and electrical reconstruction counts inner hair cells to within 4 percent (2.5 to 4.2 cells) with round-window ECochG on matched anatomy in the absence of electrode noise. With 5 µV single-sweep noise and 4,000-sweep averaging, the median error is 3.9 cells per lesion at the round window and 5.5 cells at a non-invasive ear-canal electrode. In the same census, intact ears read at a median 113 to 117 cells lost at the round window and 26 to 49 at the ear canal (Supplementary Text). Synaptic loss halves the action potential while leaving the inner-hair-cell reading unchanged, distinguishing synaptopathy from inner-hair-cell loss within the cochlea itself (Table S14).

The reconstructed cellular phenotype also provides the substrate for an objective audiogram. CWT computes peripheral auditory-nerve thresholds from three-dimensional cytometric damage profiles to a median error of 2.6 dB (R1.3). The resulting physical audiogram is designed to complement behavioral audiometry, otoscopy, tympanometry and neuroimaging of retrocochlear pathways. Its independence from behavioral responses extends the intended clinical application to infants, anesthetized patients and non-communicative populations. Beyond peripheral threshold estimation, the same acoustic recording interrogates the feedback mechanisms regulating sound transmission and cochlear amplification. In the model, stapedius reflex latency is recovered with a mean error of −0.01 to +0.04 ms (standard deviation 0.15 ms in a 5 min exam), the medial olivocochlear loop at 35 ms with no mean error, and 2 ms of trial-to-trial stapedius reflex jitter is detected in every 5 min exam.

Cochlear Wavefield Tomography provides otology with what radiology gave cardiology and oncology: a direct, spatially resolved tissue map that guides patient-specific therapy. The clinical significance of cellular tomography begins with pathology that precedes measurable hearing loss. Under the conventional 20 dB audiometric criterion, 923 of 1,740 lesioned ears in the 29-bone virtual trial were classified as normal. Normal hearing thresholds establish neither cellular integrity nor the absence of cochlear pathology. CWT resolves diffuse 2.0 percent gain decrements and detects 49.5 percent of pre-audiometric lesions in ears with clinically normal audiograms. These results establish a physical basis for surveillance of cisplatin and aminoglycoside ototoxicity and occupational noise trauma before conventional threshold shifts occur. In the development analysis, the ototoxicity flag preceded a 10 dB audiometric shift by a median of 8 weeks (25 virtual patients), or 3 weeks for extended high-frequency audiometry (29 virtual patients). This longitudinal application requires individual calibration: without anatomy-specific calibration, 47.5 percent of stable visits were flagged.

Beyond early detection, the cellular phenotype determines which biological intervention an ear requires. Gene therapy for otoferlin (OTOF) mutations is in open-label clinical trials, with early results that show its potential (*54*). It depends on surviving sensory cells, yet patients with otoferlin mutations can lose hair cells after birth (*4*). Severe or prolonged insults can leave a flat epithelium devoid of sensory cells, which has resisted ATOH1 gene therapy but could be amenable to stem cell therapy (*4*). The developers of dynamic micro-optical coherence tomography identify this distinction between surviving functional hair cells and a flat epithelium as a clinical bottleneck for patient selection and regenerative trial success (*7*). CWT provides the corresponding cellular census: outer-hair-cell survival from acoustic recordings, inner-hair-cell estimates through complementary ECochG, and the spatial extent of each lesion (R1.1 and R1.2; Tables S2 and S15). Restoration of hearing and restoration of the sensory epithelium are distinct biological endpoints. These measurements establish the basis for selecting patients for molecular correction or cellular replacement and following their biological response independently of audiometric improvement. Longitudinal CWT measurements also provide the baseline against which a patient-specific digital twin of untreated disease progression could be evaluated as a virtual control in inner-ear gene and cell therapy trials (Supplementary Text).

For cochlear implantation, patient-specific therapy requires not only identifying the surviving sensory cells but establishing their physical coordinates and frequency assignments. Human cochlear duct length varies substantially: 7 T MRI measures 36.5 ± 0.4 mm in the left ear and 35.5 ± 0.4 mm in the right ear of healthy adults (*5*), while anatomical series report outer-wall lengths of 38.6 to 45.6 mm (*33*), 30.7 to 42.2 mm (*34*) and up to 39.8 mm (*31*). Population-average tonotopic maps therefore introduce frequency-to-place mismatches during cochlear implantation, exceeding 7 semitones in some recipients (one semitone spans about 0.35 to 0.40 mm of the duct on the Greenwood map) and impairing speech-in-noise and music perception (*35–39*). CWT measures individual traveling-wave dispersion through the growth of echo arrival time with place (R1.6), deriving cochlear duct length and coordinates relative to the oval window without MRI hardware. The resulting patient-specific physical map replaces population-average Greenwood frequency-to-place assignments (*55*) (fig. S8).

Surgical navigation additionally requires locating this sensory map within the patient’s bony anatomy. Fusion CWT-CT integrates these complementary measurements: clinical CT supplies the mineralized cochlear container and surgical corridor, while CWT supplies sensory viability and individual tonotopic coordinates within that container (R3; Fig. 4). This integration establishes three applications across the surgical pathway.

Pre-operatively, Fusion CWT-CT registers sensory viability onto clinical CT navigation within a 0.11 to 0.24 mm coordinate transfer budget. The virtual trial identified the boundary of residual hearing in 96.6 percent of 116 ears across 29 temporal bones, with a median boundary localization error of 1.06 mm.

Intra-operatively, electrode contact with the basilar membrane generates a sustained 30 dB SPL emission at 15 mm in the default model tuning, approximately 50 dB above probe noise; under human-matched tuning, the tone persists at 10 to 12.5 mm. Electrode array presence is registered 6.7 to 22.9 dB above noise within 1 s. The modeled Cramér-Rao bounds on array standoff and insertion depth are 13 to 24 µm and 22 to 38 µm, respectively, at 70 dB in 64 s, defining the physical basis for radiation-free acoustic guidance.

Post-operatively, personalized tonotopic mapping addresses the frequency-to-place mismatch introduced by generalized Greenwood assignments. With cochlear duct length derived acoustically, the largest pitch-map error per bone for a long electrode array falls from a median of 8.1 to 1.9 semitones.

The spatial reconstruction of cochlear pathology also establishes the coordinates for targeted acoustic intervention. The same wavefield operator that localizes a lesion can synthesize an acoustic stimulus that concentrates mechanical motion at its position, a principle we term Targeted Acoustic Wavefield Focusing. Waves can be refocused through scattering and dispersive media (*56*), including the human skull (Supplementary Text). The cochlea requires neither an external array nor a skull correction: its own dispersion directs each frequency to its characteristic place with its characteristic delay. Cochlear dispersion provides the focusing mechanism, while the ear canal, eardrum and ossicles provide the acoustic access (R3).

The compatibility of diagnostic and targeted acoustic stimulation with inner-ear pharmacotherapy depends on whether the acoustic field perturbs the transport of drugs delivered through the round window. At 30 to 70 dB SPL, modeled round-window solute transport remains diffusion-limited, with target drug uptake reaching at most 1.10 times diffusion alone after 1 h against a registered twofold criterion. Peak shear remains at or below 0.033 Pa, approximately 360 times below the threshold of membrane sonoporation. Even at 90 dB SPL, three-dimensional Stokes streaming yields transport of 0.99 to 1.03 times diffusion, confined to a local 8.2 mm cell. These results bound the influence of diagnostic CWT and TAWF on diffusion-driven drug kinetics under the simulated conditions (R3).

The sensitivity of acoustic inversion to mechanical loading extends beyond the sensory epithelium. Because perilymph communicates with cerebrospinal fluid through the cochlear aqueduct, intracranial pressure (ICP) loads the stapes footplate and stiffens its annular ligament. CWT interrogates this pressure-dependent mechanical load (fig. S9; Table S15). Bilateral ear-canal recordings track modeled ICP changes to a mean absolute error of 1.49 mmHg in a blinded cohort of 100 virtual crew members, and 0.53 mmHg on the development arm, under the idealized incompressible round-window formulation, and 3.78 mmHg with limits of approximately ±9 mmHg in the three-dimensional model with a compliant round window. These results establish the biophysical basis for testing non-invasive stapedial ICP telemetry in the first-in-human feasibility study, with potential applications in spaceflight-associated neuro-ocular syndrome, hydrocephalus and idiopathic intracranial hypertension. Retinal optical coherence tomography has become a window into systemic health (*57*); through the stapes, the ear canal provides an acoustic route to interrogate intracranial pressure. Dual-gate cardiac pulse verification extends this stapedial window to cardiac pulsatility, resolving 1 percent cardiac-locked stapedial stiffness modulations in 92.9 percent of subjects and 0.002 to 0.005 intracochlear gain pulses in 92.9 to 100 percent with zero false detections across respiratory, arrhythmic and somatic motion controls.

The virtual clinical trial defines the operating envelope, hardware tolerances and diagnostic safeguards for the first-in-human feasibility study, in which the clinical probe and its underlying model assumptions will be tested against living cochlear physiology (*58*). The probe requires an absorbing or damped eartip at a single placement per visit, a calibration chirp at each seating, canal-area correction from pressure and velocity, converters of at least 16-bit resolution, a shared oscillator for stimulus and recording, crosstalk of −70 dB or better, and a flat microphone with in situ tube calibration. Apical imaging at 25 dB SPL requires quiet-room conditions or an insert tip providing at least 25 dB attenuation with a verified seal. Inner-hair-cell cytometry is evaluated at 4,000 sweeps and 5 µV on matched anatomy or against the ear’s baseline, while an interleaved stimulus-level ladder preserves lesion detection under a hyperactive medial olivocochlear reflex (42 of 48 lesions; Supplementary Text).

Four operational rules follow from these physical constraints and govern patient selection, spatial coverage, diagnostic interpretation and surgical compatibility (Table S16).

First, middle-ear and tympanic triage precedes cochlear mapping. Normal tympanograms, stiffened eardrums and conductive attenuation below 20 dB permit direct imaging with two-pass wideband tympanometric equalization. Conductive attenuation of 20 dB or greater, middle-ear effusion and tympanic perforation require treatment or clearance before cochlear tomography. Enforcing the probe-alone conductive flag (969 of 1,000 altered middle ears detected, 0 of 72 false flags) as an automated triage gate keeps 98.8 percent of intact cochleae behind middle-ear disease free of a lesion report while staging conductive attenuation and effusion rheology for clearance before tomography.

Second, spatial coverage follows a three-tier acquisition protocol. A first-visit broadband sweep covers 8.0 to 24.5 mm without a prior baseline or patient-specific CT. The basal turn (0 to 11 mm, above 4 kHz) is assessed longitudinally against an intra-individual baseline using the pre-emphasized basal chirp, or through autonomous limit-cycle edge tracking when steep impedance discontinuities oscillate. Deep apical mapping (20 to 28 mm, below 1 kHz) requires the dedicated apex-band protocol (214 to 764 Hz).

Third, lesion interpretation respects the physical limits of reconstruction. Adjacent lesions below the regional reporting threshold (0.20 mm in the middle turn; achieved two-point resolution 0.30 mm) are reported as a single unresolved lesion complex with total extent and cell-loss count. Lower-frequency regions apical to a strong basal lesion carry a “possibly shadowed” flag for upstream wavefield attenuation. Diffuse strial decline requires confirmation across two visits against the ear’s baseline (strial factor tracked to a median 0.004). Diagnostic inference remains restricted to the middle ear and peripheral cochlea, complementary to neuroimaging for retrocochlear evaluation.

Fourth, session ordering and surgical-route compatibility preserve the sealed acoustic boundary. Wideband tympanometry, CWT and ear-canal ECochG precede transtympanic or round-window electrode placement. Intra-operative monitoring requires surgical approaches that preserve the sealed ear canal and intact tympanic membrane, such as mastoidectomy with posterior tympanotomy, with pneumatic static-pressure sweeps omitted while the mastoid is open. Transcanal drum-elevation approaches restrict CWT to pre-operative planning and follow-up after healing and resolution of middle-ear fluid.

Cochlear Wavefield Tomography establishes the physical principles for examining the human sensory epithelium through the sound it returns. Together with Fusion CWT-CT and Targeted Acoustic Wavefield Focusing, it integrates spatial imaging, cellular quantification and targeted acoustic control within a unified technological framework and lays the foundation for a new clinical discipline. The resulting approach moves otology from the measurement of hearing impairment toward the spatial characterization of its biological substrates, individualization of therapeutic targets and longitudinal measurement of tissue response. The echo the cochlea has always returned to the ear canal thus becomes a spatial coordinate system for inner-ear medicine.

## MATERIALS AND METHODS

We conducted a blinded virtual clinical trial of Cochlear Wavefield Tomography, following the design of the FDA Virtual Imaging Clinical Trial for Regulatory Evaluation (VICTRE) (*13*). Model credibility was assessed under the risk-informed framework of American Society of Mechanical Engineers (ASME) V&V 40 (*59*) and the 2023 FDA guidance on computational modeling (*22*). Simulation procedures followed the Good Simulation Practice consensus (*60*), and diagnostic accuracy was reported according to the Standards for Reporting of Diagnostic Accuracy (STARD) (*61*) (fig. S11).

### Study architecture and endpoints

All results derive from one architecture (Fig. 7): the CWT probe acquires the wavefield, the CWT Reader Engine reconstructs it, and the blinded virtual clinical trial scores it behind the Anti-Inverse Crime Firewall. The virtual CWT probe (Fig. 7A) acquires five observables: the backscattered intracochlear wavefield, its level-dependent compression, the tympano-ossicular transfer function, electrocochleographic potentials and spontaneous otoacoustic emissions (Fig. 7B). Inversion through the digital twin maps these observables onto three modalities, CWT, Fusion CWT-CT and TAWF (Fig. 7C), each linked to its clinical applications (Fig. 7E) by a specified biophysical mechanism (Fig. 7D). The primary endpoints are the two-point resolution and single-lesion localization of the sealed resolution bank (R1.1). The secondary endpoints are cytometry, the objective audiogram, middle-ear deconvolution, the comparison with otoacoustic emissions and held-out tonotopy (R1.2 to R1.6). R2 and R3 report the platform extensions: systemic observables, Fusion CWT-CT and TAWF. Development examples are labeled as such, and blinded benchmark outcomes were scored behind the Anti-Inverse Crime Firewall (Fig. 6).

### Anatomical datasets and computational model construction

Eight human temporal bones from healthy adult donors in Germany were evaluated from the OpenEar dataset (*11*). The specimens had been chemically fixed and vacuum-embedded before cone-beam CT acquisition and coregistered with optical micro-slicing at 50 × 50 × 150 µm, without decalcification shrinkage. Reported geometric reconstruction errors ranged from 0.034 to 0.090 mm. Six specimens satisfied the numerical stability criteria and were retained for the primary experiments. Two were excluded because their computational models exhibited spontaneous oscillations without sustained stimulation, which persisted after repeat reconstruction and testing at three spatial grid resolutions; they were therefore excluded from analyses requiring stable specimen-specific cochlear models.

The CWT Reader Engine was developed on one reference specimen (DELTA), reconstructed at 62.6 µm voxel resolution with a basilar-membrane length of 33.58 mm. Its parameters were locked before evaluation on five held-out specimens (ALPHA, GAMMA, EPSILON, ZETA and ETA), reconstructed at 125 µm voxel resolution with basilar-membrane lengths of 29.50 to 32.27 mm. All six anatomies contributed to the primary tomographic experiments, with reference and held-out evaluations distinguished in the analysis (fig. S12).

Two publicly available human anatomical collections provided complementary independent validation. The Göttingen collection of Schaeper et al. included an excised human cochlea (H02), stained with osmium tetroxide and imaged by synchrotron X-ray phase-contrast tomography at beamline BM18 of the European Synchrotron Radiation Facility (*23*). The scan shows the basilar membrane directly, and its width was landmarked on 59 sections. These measurements supported evaluation of anatomical reconstruction accuracy (membrane position, width, duct curvature and surface roughness), of the effect of incorporating the measured membrane dimensions into the computational model, and of the sensitivity of lesion reconstruction to anatomical variation. Additional analyses evaluated membrane localization from osseous anatomy alone.

The Human Bony Labyrinth collection of Wimmer et al. comprised 23 human bony labyrinths with coregistered clinical CT (0.15 × 0.15 × 0.2 mm voxels) and micro-CT (0.06 mm voxels) (*24*). These data were used to establish the anatomical arc-length frame and coordinate systems, characterize the cochlear dimensions A, B and H, and build the clinical CT bridge (R3): agreement of clinical CT with micro-CT surface geometry, cochlear duct-length estimation from clinical CT, and deviations from Greenwood-based anatomical predictions. Because the available segmentations did not separately delineate the cochlear turns, specimen-specific duct lengths could not be measured directly from those labels. For these specimens, the DELTA reference cochlear geometry was scaled to each specimen’s measured anatomical dimensions. Twenty-two models satisfied all 14 numerical acceptance criteria. One met 13 of the 14 criteria and was excluded from subsequent population-scale experiments.

A second Göttingen specimen (H11) provided the anatomical reference for the cochlear-implant experiments (*23*). This whole human temporal bone, fixed in paraformaldehyde and unstained, had been implanted through the round window with a 49-LED optical cochlear implant prototype fully inserted into the scala tympani. It was imaged by synchrotron X-ray phase-contrast tomography at beamline BM18 at 12.37 µm voxel resolution. The implant carrier was segmented and its position relative to the cochlear partition assessed across 207 intersecting sections.

From this scan CWT-Auris built two ears, one without and one with the segmented implant carrier in the scala tympani. Both retained the specimen’s basilar-membrane length of 25.25 mm. The CWT Reader Engine, locked on DELTA, read both (Table S17). The two ears were paired computational reconstructions of one specimen rather than independent anatomical specimens.

In the population-scale experiments, the computational cohort comprised 30 models: six accepted OpenEar models, 22 accepted Wimmer-derived models, and two additional models in which the DELTA reference geometry was scaled to the measured dimensions of the two excluded OpenEar specimens. Both additional models satisfied all 14 numerical acceptance criteria. The registered population-scale trial drew its laboratory and clinical cohorts across all 30 models; the other population-scale experiments used all 30 models or registered subsets of them.

The cohort therefore comprised 28 accepted models associated with distinct anatomical source specimens and two scaled derivatives. The Wimmer-derived models and the two additional OpenEar models shared the DELTA reference cochlear geometry and differed in their specimen-specific scaling. Accordingly, the 30 models were not considered 30 independently reconstructed cochlear anatomies. None of the Göttingen specimens contributed to the population-scale experiments.

### CWT probe and acquisition

CWT-Auris reproduces the recordings of the virtual CWT probe, the ear-canal device of the planned first-in-human feasibility study: pressure and particle-velocity sensors, a stimulus set of clicks, level-ladder chirps and targeted micro-bursts, two-pass wideband tympanometry (WBT) across seven static-pressure steps, and electrocochleography. From these, CWT synthesizes three coregistered signal streams: middle-ear biomechanical transfer functions (via WBT, validated against a virtual umbo laser Doppler vibrometry channel), cellular evoked potentials (via ECochG), and the retrograde intracochlear acoustic wavefield (via pressure and velocity). The CWT Reader Engine mathematically separates middle-ear mechanics from the retrograde wavefield to reconstruct spatial maps of cellular pathology, quantify cellular populations and measure systemic physiological parameters (Fig. 7).

The CWT probe modeled in the trial is one ear-canal device that pairs an Etymotic ER-10X pressure microphone (self-noise −17 dB SPL at 1 kHz) with a Microflown PU Mini particle-velocity sensor, with no optics, combined with static-pressure wideband tympanometry (sealed eartip and pressure sweep). From the ear-canal pressure *P* and particle velocity *U* it separates incident and reflected waves in the canal, calibrates the forward pressure delivered to the eardrum, and runs two-pass wideband tympanometry across seven static-pressure steps. Every simulated recording carries the calibrated self-noise of both sensors and a randomized 0.3 dB gain and 1° phase calibration error, and the front end discards frames that fail its time-of-flight and pressure-velocity correlation checks. The engineering of the clinical console, its signal processing and a bench calibration rig forms the hardware protocol of the planned first-in-human feasibility study.

### CWT Reader Engine

The CWT Reader Engine comprises two inversion modes and receives only the recordings and their noise. First, the wavefield back-projection and session solvers share no code with CWT-Auris; locked on DELTA, they were applied across all other anatomies with automated per-ear level-ladder and place-stretch adaptation. Second, the exact-scattering Woodbury solver evaluates candidate lesions through linearized partition operators in two arms: using each build’s own linearized operator (matched-anatomy upper bound) or DELTA’s coarse operator across the eleven other builds without refitting. It estimates the place, longitudinal width and survival fraction of each lesion and personalizes the Greenwood map from the phase delays measured in each ear. The exact-scattering reconstruction solves the echo of each candidate lesion exactly through the low-rank Woodbury identity on the sections within ±3.0 mm of three reading windows (9, 15 and 23 mm on the reference duct, scaled to each duct), with one complex calibration factor fitted on noise-free single lesions of the reference anatomy and a model-error term of 4 percent with the patient’s own anatomy and 20 percent across anatomies, and chooses among no lesion, one lesion, one stiffened lesion and two lesions by a Bayesian information penalty. Its sealed bank held 40 ears on each of 12 builds (the six specimens on surface and label-volume grids): 14 lesion pairs 0.05 to 1.0 mm apart, 12 single lesions of 0.05 to 0.5 mm half-width, 4 scars, 4 smooth losses, 4 intact ears and 2 scattered gaps, each with its intact twin, recorded with a broadband chirp (50 Hz to 9 kHz) and an apex-band chirp at 25 dB SPL and read after 4 and 64 s of recording with two noise draws; ears whose lesion rings were routed to the limit-cycle channel by a registered rule and scored as unread in the exact-scattering count. The locked back-projection read the same recordings as comparator (fig. S2). For the all-acoustic middle-ear differential and effusion rheometry, the reader fits the tympanic reference plane τ jointly, minimizing the tympano-ossicular inversion residual from the baseline canal geometry, separates retrotympanic fluid mass from viscoelastic damping, and evaluates the early time-domain response (0 to 3 ms) together with mid-band echo attenuation to differentiate a third window. This middle-ear reader uses the same lumped two-port middle ear as the generator.

### CWT Human Auditory Apparatus Digital Twin Engine (CWT-Auris)

CWT-Auris is the first end-to-end, anatomically authentic digital twin of the complete human auditory apparatus (Fig. 5; Table S18). It integrates external-ear acoustics, middle-ear transmission, cochlear fluid mechanics, basilar-membrane motion, hair-cell transduction, auditory-nerve activity and far-field electrophysiological responses. As in functionalized anatomical models (*21*), it combined specimen-specific cone-beam CT and micro-slicing anatomy with physiological dynamics, neural transduction and anatomical variability across virtual ears.

The cochlear geometry came from the six accepted OpenEar specimens. Each specimen was built twice, once from its published surface model and once from its segmentation label volume, giving the twelve model configurations (builds) of the trial. The external ear was represented by an acoustic waveguide, 25.0 mm long in the reference ear, coupled to a two-port middle-ear model with a 55.0 mm² tympanic membrane, an ossicular lever ratio of 1.30, annular-ligament suspension and each specimen’s own stapes footplate (1.747 to 3.574 mm²). Each virtual ear drew its own ear-canal length (23.0 to 27.0 mm) and its own roughness realization. Cochlear fluid dynamics were represented by three-dimensional potential flow with Stokes boundary-layer shear. On the reference production grid the fluid was discretized into 12.3 million tetrahedral elements and the basilar membrane into 4,593 longitudinal sections; the trial builds used coarse grids of 2,635 to 3,063 sections. The sections are coupled only through the cochlear fluid. Expanding the partition from one to five width modes changes the ear-canal response by 0.009 dB and 0.0002 cycle when hair cells drive the first mode only; in the three-dimensional ear, with the outer-hair-cell force normalized to the first mode and acting on the plate, the one-mode form departs by up to 0.77 dB and 0.022 cycle at 1.6 to 4 kHz, and three modes match five to 0.016 dB and 0.0007 cycle. Direct numerical verification confirms complex symmetry of the three-dimensional fluid-coupled partition operator (adjoint equals forward to 3.9 × 10^−14^ on six builds).

Active outer-hair-cell mechanics were represented by Zweig delayed stiffness with Verhulst velocity-dependent pole compression (*62*); the feedback law and its table of low-level poles along the duct were taken from that model unchanged. On the reference anatomy the low-level gain of active over passive mechanics was 19.9 dB at 250 Hz, 29.0 dB at 1 kHz, 41.3 dB at 4 kHz and 46.1 dB at 8 kHz, and at the 4 kHz place the input-output function grew at 0.99 dB/dB up to 20 dB SPL and at 0.33 dB/dB from 20 to 60 dB SPL. The model represents hair cells as a survival fraction per section; the densities of 400 outer and 100 inner hair cells per millimeter convert survival into cell counts. Inner hair cells drove Bruce-Erfani-Zilany (BEZ2018) ribbon-synapse models (*63*) across 599 characteristic-frequency channels on the reference production grid, each with 19 auditory-nerve fibers (13 high-, 3 medium- and 3 low-spontaneous-rate) (*63*). Unitary far-field response functions were used to synthesize the cochlear microphonic, summating potential, action potential and auditory brainstem responses (*62, 64*).

The governing equations were integrated in the time domain by an adaptive Dormand-Prince (DOPRI5) solver with relative tolerance 10^−3^ and absolute tolerance 10^−15^, and signals were recorded at 100 kHz. The delayed outer-hair-cell feedback is held on that 100 kHz sample grid, so the 10 µs sample interval bounds the integration step. Convergence was tested on the most demanding output, the tone a narrow lesion sustains: the production and coarse grids agreed in frequency within 0.12 percent, and halving the solver tolerance or doubling the sample rate to 200 kHz left it unchanged to the digit. Collapsed to one mode across the membrane, the independent full three-dimensional reference model reproduced the engine to 1.8 × 10^−11^.

The cochlear mechanics were calibrated in two steps. First, each section’s resonance was scaled iteratively, with the fluid load included, until tones at 28 probe frequencies spanning 5 to 93 percent of the duct peaked at their Greenwood places (A = 165.4, a = 2.1, k = 0.88) (*55, 36, 39*), scaled to the specimen’s own basilar-membrane length; the residual place error on the reference anatomy was 0.006 mm or less. Second, the basilar-membrane velocity for a 1 kHz tone at −10 dB SPL with active and with passive mechanics set the two velocity knees of the compression law. The middle-ear parameters were set from representative literature values (*65–67*). For middle-ear performance, the stapes transfer function was compared with the published human temporal-bone measurements of Rosowski (*68*), using the transfer-function approach described in ASTM F2504. The engine fell within the reported 95 percent reference band at 16 of 31 frequencies, with deviations reaching 13 dB above the reference below 450 Hz and 19 dB below it above 4.5 kHz. The independently calibrated full three-dimensional reference model fell within the band at 29 of 31 frequencies. The band bounds the mean of published study means, and individual cadaver ears often fall outside it (Supplementary Text). The ear canal and middle ear were checked against the IEC 60318-4 occluded-ear simulator, with the impedance inside its tolerance at 1 to 1.5 kHz in 10 of 12 builds. The receptor-potential input to the synapses was scaled once against the BEZ2018 hair cell (direct-current part ×2.50, alternating part ×1.64). Synaptic (0.8 ms) and neural conduction delays (0.35, 0.6 and 1.1 ms) were set once on the intact reference cochlea and frozen, giving auditory brainstem response waves I, III and V at 1.50, 3.70 and 5.70 ms for a 70 dB peSPL click.

### Anti-Inverse Crime Firewall

The trial followed the design of the FDA VICTRE framework (*13*) and the ASME V&V 40 standard (*59*). An Anti-Inverse Crime Firewall separated truth generation from reconstruction: ground truth for every ear was cryptographically sealed before scoring, and the back-projection and session solvers share no code or matrices with CWT-Auris. To test whether sub-millimeter localization rests on the shared hair-cell law or on linearization, the exact-scattering reconstruction was also read across unseen geometries, discretizations and 32 further temporal-bone builds, with a different partition physics in the inverter, and against a nonlinear time-domain refinement.

The Anti-Inverse Crime Firewall partitions truth generation from inverse reconstruction across three explicit regimes. First, the wavefield back-projection and session solvers share no code or numerical matrices with CWT-Auris; frozen on the reference anatomy (DELTA), they invert wavefields across five held-out donor anatomies and an independent full three-dimensional ear model (whose matched linear configuration agrees with CWT-Auris to 1.8 × 10^−11^; fig. S12). Second, the exact-scattering Woodbury solver inverts nonlinear, noisy time-domain recordings through linearized partition operators, evaluated cross-anatomically across unseen geometries and discretizations using DELTA’s operator alone, and within each build’s own geometry as a matched-anatomy upper bound; the locked solver was also challenged across six alternative cell-death mechanisms, and with a different partition physics in the inverter (a five-mode viscous plate) it placed cross-model middle-turn singles to a median 28 µm (13 of 15 read as one) on banks whose truth had been opened, while a nonlinear time-domain Gauss-Newton refinement started from the linear answers moved them by a median 8 µm in the middle turn at 4 s and 0 to 1 µm at the apex (49 µm in the middle turn at 64 s). Third, inner-hair-cell counts and model audiograms are obtained by forward mapping the reconstructed mechanical profiles through the twin’s electrode lead-field and auditory-nerve threshold operators. Ground truth for all sealed cohorts was locked under SHA-256 manifests prior to final scoring (fig. S11) using the verified, locked normalization pipeline. The sealed manifests, the locked solver versions and the scoring records are kept as design records. The exact-scattering reader returns no lesion on 14 of 14 unchanged ears, recovers the true place in 0 of 14 phase-scrambled and 0 of 14 time-reversed echoes, which it calls diffuse in 11 and 10 of 14, and still finds 14 of 14 lesions against another ear’s baseline from the same build, so its localization rests on coherent echo phase. Four ears generated from a 31-ear shape model (basilar membrane 28.13 to 35.37 mm) pass all 14 physical gates without tuning.

The trial follows the workflow set out for virtual clinical trials (*69*): registration before the read, model verification and validation, external validation on independent datasets, and reporting standards. The FDA credibility guidance applies to first principles-based (physics-based or mechanistic) models, as distinct from statistical or machine-learning models, and to Investigational Device Exemption applications among other device submissions (*22*); CWT-Auris and the CWT Reader Engine are both physics-based models. The question of interest, context of use, model risk, evidence by FDA category and ASME V&V 40 credibility factors are reported as a credibility assessment (Supplementary Text; Table S19, Table S20 and Table S21).

### Virtual patient cohort

Lesions were focal Gaussian decrements of outer-hair-cell survival with half-widths down to 50 µm, lesion pairs, stiffened scars, smooth losses, scattered gaps, diffuse strial loss and inner-hair-cell loss. Each virtual ear was recorded as a clinical probe records it: ear-canal sound pressure (*P*) and particle velocity (*U*), a wideband tympanometry sweep at seven static-pressure steps with laser Doppler vibrometry of the umbo as comparator, temperature and humidity, a gyroscope and electrocochleography (fig. S3 and fig. S4). The recordings carry ER-10X microphone self-noise (−17 dB SPL at 1 kHz), PU Mini thermal noise with a randomized 0.3 dB gain and 1° phase calibration error, probe re-seating within ±1.5 mm in 23.0 to 27.0 mm canals, canal warming from 32 to 37 °C, seal leaks, head motion, swallowing, cardiac pulsation (0.2 to 1 dB, with ±5 to 30 percent ligament stiffness), breathing (0.5 to 2 dB), posture changes up to eightfold, a hyperactive medial olivocochlear reflex and conductive middle-ear pathology. The front end discards frames that fail time-of-flight and pressure-velocity checks.

In total, 17,768 virtual ears were generated and reconstructed, each a complete configuration of anatomy, lesion profile and recording condition. Each question was answered on its own cohort, generated and sealed separately (Table S22). The 30 population-scale models (see Anatomical datasets) sit alongside these primary cohorts and are not counted in the 17,768. Full methods are given in the Supplementary Materials. Dedicated cohorts additionally evaluated retrotympanic effusion mass and damping rheometry (130 sealed ears on the five held-out OpenEar anatomies plus 26 development ears on DELTA), third-window differentiation (0.5 and 2.0 mm² windows against stapedial fixation, sensorineural loss and intact controls at noise levels up to three times the probe floor; rule fixed on DELTA, read once on ZETA), endolymphatic hydrops and strial separation, and cardiorespiratory pulsatility controls in 56 virtual patients on 14 temporal bones; these cohorts are not counted in the 17,768.

We engineered CWT from the outset to operate under the physiological, anatomical and environmental conditions encountered in clinical practice. A virtual cohort can be driven to extremes that no clinical trial can stage (*14, 15*), and the trial evaluated CWT under modeled physiological noise (motion, speech, cardiorespiratory pulsatility, probe reseating drift, humidity, and temperature), 75% cerumen occlusion of the ear canal in 187 ears (with canal acoustics evaluated across 10,000 3D cerumen geometries), eardrum stiffening, and 72 dB(A) spaceflight cabin noise.

### Statistical analysis

Endpoints and decision rules were registered before each sealed bank was opened and scored once. Detection AUC against cellular truth was averaged over 30 readers per test, with 95 percent confidence intervals from 2,000 bootstrap resamples over bones, ears and readers. Tests were exact McNemar for paired detections, sign tests and Spearman correlation across bones, and a registered 10-point non-inferiority margin. Errors are medians with 90th percentiles; intracranial-pressure agreement is mean absolute error with limits of agreement.

## Data Availability

The numerical results, experimental datasets and supporting analyses are available from the corresponding author upon reasonable request. No new physical research materials were generated in this computational study. CWT-Auris is a proprietary biomedical technology. The governing equations, computational methods and experimental protocols are described in the manuscript and Supplementary Materials.

https://doi.org/10.1038/sdata.2018.297

https://doi.org/10.5281/zenodo.3355272

https://doi.org/10.25625/V3YSYD

## Acknowledgments

We thank CSC, IT Center for Science, Finland, for access to the Roihu supercomputer.

## Author contributions

Z.H.A. conceived CWT, formulated the inverse-scattering framework, and developed the CWT Reader Engine: adjoint wavefield back-projection, the exact low-rank Woodbury solver, and acoustic and optical middle-ear deconvolution. Z.H.A. engineered the CWT Human Auditory Apparatus Digital Twin Engine (CWT-Auris), an anatomically authentic digital twin of the complete human auditory apparatus, coupling 3D potential-flow fluidics, active nonlinear micromechanics, and electrophysiology. Z.H.A. constructed simulation meshes from the OpenEar temporal-bone models (*11*), developed the Fusion CWT-CT radiological coregistration, time-reversal wavefield focusing, and cellular cytometry, identified and formulated the clinical translational applications, executed the blinded virtual clinical trial behind the Anti-Inverse Crime Firewall, prepared the figures and tables, and wrote the original manuscript. A.A.M. and A.A. supervised the study, and reviewed and edited the manuscript.

## Data, code, and materials availability

The numerical results, experimental datasets and supporting analyses are available from the corresponding author upon reasonable request. No new physical research materials were generated in this computational study. Figs. 3 and 4 and fig. S10 are renderings of the public temporal-bone datasets OpenEar DELTA (*11*) and H11 (*23*); the CWT readouts shown are given in the legends. CWT-Auris is a proprietary biomedical technology. The governing equations, computational methods and experimental protocols are described in the manuscript and Supplementary Materials.

## Supplementary Materials

Materials and Methods

Supplementary Text

Figs. S1 to S15

Tables S1 to S27

References (79 to 220)

## Supplementary Materials for

### Materials and Methods

#### CWT-Auris

##### Anatomical Acquisition, Discretization, and 3D Potential-Flow Solver

Three-dimensional cochlear geometries were derived from de-identified human temporal-bone segmentations from cone-beam computed tomography (CT) and optical micro-slicing (*79–82*) (specimens DELTA, basilar-membrane length 33.58 mm, 62.6 µm voxels; ALPHA, 29.50 mm; GAMMA, 32.27 mm; EPSILON, 30.18 mm; ZETA, 29.52 mm; ETA, 30.93 mm, 125 µm voxels, smoothed with 20 Taubin passes; OpenEar consortium (*11*), CC-BY 4.0; secondary data exempt from institutional review board oversight). Crucially, these anatomical phantoms provide a structural ground truth that bypasses the severe physical artifacts inherent to classical histology and synchrotron radiation. Whereas standard histological processing induces up to 20% tissue shrinkage via decalcification, and synchrotron X-ray phase-contrast tomography must stay below the dose at which gas bubbles form, bubbles that can mechanically rupture Reissner’s membrane (*23*), the OpenEar donor temporal bones were chemically fixed and embedded in vacuum-cured epoxy resin prior to serial slicing (*11*). This physical immobilization locked the delicate, compliant soft-tissue boundaries, specifically the basilar membrane, the tympanic membrane, and the ossicular suspensory ligaments, into their native three-dimensional configurations without decalcification distortion. Multimodal coregistration of high-resolution cone-beam CT and destructive true-color optical micro-slicing (50 × 50 × 150 µm resolution) achieves a histologically validated mean geometric reconstruction error of only 0.034 to 0.090 mm (*11*). Consequently, the fluid-structure boundaries assigned to our P1 tetrahedral Laplace solver operate on absolute physical tolerances rather than idealized approximations. Furthermore, spanning basilar-membrane lengths from 29.50 to 33.58 mm across the six specimens (a 4.1 mm range, about ±2 mm around the 31.5 mm midpoint), alongside stapes footplate areas from 1.747 to 3.574 mm² (*11*), the digital phantom library directly incorporates the extreme morphological variance of the human cochlear duct (*33, 83, 34*). Rather than scaling a single canonical geometry, this forces the Cochlear Wavefield Tomography (CWT) inverse scattering operator to navigate native inter-individual shifts in modiolar taper, cross-duct hydrodynamic cross-sections, and scalar fluid mass loading. Benchmark evaluations utilized DELTA across surface and label-volume builds. Cross-specimen validation utilized ALPHA through ETA, each passing the same 14 model gates as DELTA. Specimens BETA (32.40 mm) and THETA (35.88 mm) were excluded at the forward-model freeze, before the CWT Reader Engine was run on any specimen. Both cochleae pass every gate alone; coupled to the lumped middle ear, a click fails to decay (residual velocity at 90 to 100 ms, 7.0 × 10^−5^ m/s for BETA and 8.9 × 10^−6^ m/s for THETA). The place of the oscillation changes across three builds of the same specimen (BETA 2.6 to 8.2 mm, THETA 6.9 to 8.9 mm), which identifies it as a property of the middle-ear coupling. Every included specimen passes the click-decay gate; DELTA retains 7.9 percent of a click at 36 to 40 ms against a 10 percent limit. Morphometric analyses show that human cochlear length spans up to 39.8 mm with up to 3.0 turns (*31*). Specimen-specific stapes footplate areas ranged from 1.747 to 3.574 mm² (3.26 mm² on DELTA). Across adult human temporal bones, micro-CT segmentation establishes that the fluid volume of the scala media averages only 5.67 µL (*31*). Under this micro-scale volumetric constraint, cross-duct hydrodynamic mass loading and viscous boundary-layer dissipation represent the dominant mechanical impedance. The DELTA fluid domain was meshed into 12.3 million tetrahedra and 2.9 million degrees of freedom in Gmsh, with scala tympani and scala vestibuli joined at the helicotrema, where paired wall nodes were welded. Basilar-membrane boundaries were partitioned into 4,593 graded sections (lengths 4.1 to 49.6 µm; adjacent ratio ≤ 1.03; coarse mesh: 3,063 sections, gain within 0.07 dB and *Z*_coch_ within 2.6% of the production grid). P1 tetrahedral finite-element Laplace equations were solved via sparse Cholesky factorization, with the stapes footplate as node 0 and the round window as a pressure release. The fluid mass matrix was assembled as **M** = *ρ***G**^T^**K**^−1^**G** (*ρ* = 1000 kg/m³). Wall shear was assembled as **B** = **Φ**^T^**SΦ** (*ν* = 0.7 × 10^−6^ m²/s). Analytic benchmarks reproduced a rectangular duct to 0.04% and plug flow to 10^−13^.

##### Three-dimensional tonotopic coordinates

The intracochlear acoustic wavefield is governed by a 3D potential-flow Laplace formulation. Coherent backscatter is natively generated by mechanical impedance gradients along the organ of Corti.

Place along the duct follows the Greenwood map scaled to each anatomy’s basilar-membrane length: section stiffness is calibrated so that each tone peaks at its scaled Greenwood place, and a reconstructed lesion at characteristic frequency *f*_c_ lies at arc length *s*(*f*_c_) from the basal end of the basilar membrane. Arc length is converted to three-dimensional coordinates on the anatomy itself: the basilar-membrane centerline is traced on the specimen surfaces between the scala tympani and the scala vestibuli, and each reconstructed position is placed at the point of that centerline at arc length *s*, which gives its *x*, *y*, *z* coordinate in the specimen frame (R1.6). On clinical CT the same arc length is carried onto the lumen centerline of the patient’s scan (R3).

##### Time-Domain Partition and Middle-Ear Mechanics

Mechanical integration was implemented using an adaptive Dormand-Prince (DOPRI5) time-domain solver at 100 kHz sampling on high-performance computing resources. Integration in the time domain exposes any instability of the active model, which a frequency-domain solution alone can conceal (*84, 85*). Partition mass density was set uniformly to 2.745 kg/m², corresponding to the Verhulst 2018 basal partition mass. Active micromechanics followed Zweig delayed stiffness in Shera pole form with Verhulst velocity-dependent pole compression (*86, 62*). Outer-hair-cell loss was represented as a local scaling of the active partition impedance, in which zero corresponds to the absence of outer hair cells (*87*). Section stiffness was calibrated once in the frequency domain so that each tone peaks at its Greenwood place. Stokes boundary-layer dissipation and mass matrices were evaluated at Greenwood characteristic frequencies *ω*_i_, and sections were coupled only through the fluid (*88*). Coupling adjacent partition elements strictly through the 3D fluid matrix (**M**) and boundary-layer shear (**B**), without direct longitudinal structural stiffness, is directly justified by human ultrastructure. Electron microscopy demonstrates that functional onset requires cavitation of the tunnel of Corti and spaces of Nuel (*89, 32*), isolating outer-hair-cell basolateral membranes within fluid spaces and eliminating solid longitudinal tissue shear. Furthermore, scanning electron microscopy reveals that while human inner hair cells (IHCs) maintain a uniform height, adult human outer hair cell (OHC) somatic bodies and stereocilia physically elongate from the basal to the apical turn (*32*). This base-to-apex cellular gradient forms the anatomical engine for the progressive reduction in active partition impedance and delayed-stiffness history along the Greenwood place axis. Middle-ear dynamics included eardrum area 55.0 mm², ossicular lever ratio 1.30, and stapes footplate area (3.26 mm² on DELTA). The ear canal (*L* = 25.0 mm, *A* = 44.0 mm², *Z*_0_ = 9.12 × 10^6^ Pa·s/m³) was integrated as an acoustic delay line with four-point cubic interpolation; outer-hair-cell delay history used cubic Hermite interpolation. Stapes motion was integrated monolithically as node 0. Middle-ear mechanics were parameterized with human literature values. For reference, the isolated stapedial annular ligament is linear elastic up to deflections of about 100 nm, with a stiffness of about 120 N/m measured by atomic force microscopy (*66*), and the whole chain measured at the incudostapedial joint has a quasi-static stiffness of 200 to 500 N/m in normal ears (*65*). Ears were integrated in batches: 256 ears ran in 76.8 s, a 20.7-fold speedup over sequential execution, with outputs identical to single-ear runs.

The stapes and the basilar-membrane sections form one coupled system on the three-dimensional fluid. As in image-based coronary flow models, where the three-dimensional domain is coupled to lumped-parameter models of the heart and microcirculation (*90*), the three-dimensional cochlear fluid is coupled to a lumped two-port middle ear at the stapes. With generalized coordinates **q** = [*ξ*, *w*_1_, …, *w*_*N*_], *ξ* the stapes displacement into the cochlea and *w*_*j*_ the deflection of section *j* toward the scala tympani, the system obeys

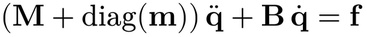

where **M** is the fluid mass matrix, **B** the Stokes wall-shear matrix and **m** the stapes and partition masses. The forces are *f*_0_ = *A*_fp_ *p*(*t*) − *c*_*s*_ *ξ̇* − *k*_*s*_ *ξ*, *f*_*j*_ = −*m*_*j*_ *g*_*j*_ : the stapes is driven through its footplate by the pressure of the ear canal and middle ear and restrained by the annular ligament, and each section receives the outer-hair-cell feedback *g*_*j*_. The feedback follows Zweig’s delayed stiffness in Shera’s pole parameterization (*86*):

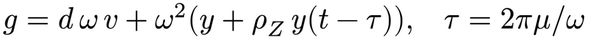

with *ω* the section’s resonance, *v* and *y* its velocity and deflection, and *d*, *ρ*_Z_ and *μ* set by the section’s pole. Outer-hair-cell survival *q*_*j*_ sets the starting pole of each section,

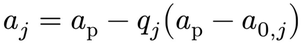

so that an intact section (*q*_*j*_ = 1) keeps its amplified pole and a section without outer hair cells (*q*_*j*_ = 0) is passive; the velocity-dependent law of Verhulst then moves the pole toward the passive value at high level (*62*).

##### Transfer-matrix model of the middle ear

A lumped two-port dynamic transfer matrix (T_ME_) coupled to a 3D cochlear fluid solver is better suited to the inverse problem than a solid-mechanics finite-element analysis (FEA) mesh of the ossicles.

While micro-CT accurately captures geometry (bone morphology, volume, surface boundaries), meshing the interior volume of the bones with 3D solid elements adds millions of degrees of freedom that resolve negligible internal strains while contributing nothing to acoustic wave transmission. Introducing a 3D solid FEA model would require dozens of unmeasurable local mechanical parameters (Young’s moduli, Poisson’s ratios, shear moduli, Rayleigh damping coefficients) to be assumed or manually tuned. This leads to severe model overparameterization and adds epistemic uncertainty without adding measured information, whereas lumped parameters (*M*, *R*, *K*) are directly calibrated against experimentally verified, standardized human temporal-bone data (such as the ASTM F2504 normative band and Dobrev et al. 2018 optical force measurements (*65*)).

The ossicles move predominantly by rotation and translation, and the transfer matrix of the chain is measured in each ear by two-pass wideband tympanometry. Over 99% of middle-ear compliance is concentrated in the soft-tissue boundaries: the tympanic membrane, the incudomalleolar/incudostapedial synovial joints, and the stapedial annular ligament. Within the clinical audio band, the malleus-incus complex acts predominantly as a rigid body pivoting about its anatomical ligamentous axis, and the stapes acts as a rigid piston rocking within the oval window niche. The reconstruction was also tested on an independent full three-dimensional ear that models the eardrum, ossicles, round window and footplate in three dimensions (Supplementary Text).

Micro-CT cannot measure the anisotropic viscoelasticity of the annular ligament, the nonlinear collagen fiber alignment of the pars tensa, the pre-stress of the tensor tympani tendon, or the micro-frictional damping of synovial fluid in the joints.

##### Electrophysiological and Synaptic Modeling

Peripheral electrophysiology was evaluated using the Altoè-Verhulst inner-hair-cell transduction model coupled to the Bruce-Erfani-Zilany ribbon synapse (*63*) (BEZ2018), compiled from its published C source. The receptor potential entered the synapse with fixed DC and AC scales (× 2.50 and × 1.64). The synapse model ran across 599 characteristic-frequency channels (125 Hz to 12 kHz; 13 high-, 3 medium- and 3 low-spontaneous-rate fibers per channel) with deterministic random seeds. This 19-fiber complement models the native human auditory nerve, where 90% to 95% of spiral ganglion neurons are Type I radial fibers synapsing exclusively on IHCs (*53*). Transmission electron microscopy of the human organ of Corti confirms that human IHC active zones harbor dense clusters of 2 to 5 distinct synaptic ribbons opposite the postsynaptic density (*89*), providing direct physical grounding for the BEZ2018 multi-pool vesicle release dynamics. Intrinsic synaptic delay was set to 0.80 ms. Scalp-recorded far-field potentials used Verhulst unitary response scalers (*62, 64*) (M1, M3, M5) for nerve, cochlear nucleus, and inferior colliculus stages, with fixed axonal conduction delays (0.35, 0.60, 1.10 ms) calibrated to intact DELTA latencies (1.50, 3.70, 5.70 ms for 70 dB peSPL clicks). Round-window electrocochleography (*88*) was modeled through longitudinal dipole weighting exp(-s/*λ)* (*λ* = 5.0 mm), resolving cochlear microphonic (>100 Hz), summating potential (<100 Hz), and action potential components. The spatial decay constant *λ* = 5.0 mm reflects the 3D anatomical Euclidean distance from the round window niche across the human basal turn to the start of the second turn (vector magnitude 4.5 to 5.2 mm) mapped by correlative micro-CT (*31*), beyond which extracellular IHC currents are geometrically shielded by the bony modiolus. Outer-hair-cell currents followed a two-state Boltzmann transducer on bundle displacement, inner-hair-cell currents followed the receptor potential, and the neural component followed the channels’ summed discharge rates relative to rest.

#### Virtual CWT probe

##### Acoustic Stimulus Protocols and Transducer Noise Modeling

Stimuli were synthesized at 100 kHz sampling, windowed with 20% Hann tapers extending from *f*_1_/1.2 to *f*_2_ · 1.2. Waveforms comprised 100 µs condensation clicks (50, 70 dB peSPL) (*91*) and logarithmic chirps across low (0.25 to 1.0 kHz, 50 ms), mid (1.0 to 4.0 kHz, 20 ms), and high (4.0 to 10.0 kHz, 5 ms) bands. Once saturation is matched, the cochlea processes broadband components as it processes tones, so each chirp level samples one operating point of the amplifier (*87*). High-frequency chirps incorporated forward pre-emphasis equalizing cochlear input pressure (+11.5 dB at 4 kHz, +21.0 dB at 6 kHz, +26.6 dB at 8 kHz, +30.0 dB at 10 kHz, capped at 30 dB). Compression ladders used four intensity rungs (35, 45, 55, 65 dB sound pressure level [SPL]). Saturation and cell loss act on the same active term of the partition; the four-level ladder separates them, since saturation follows stimulus level and cell loss does not (*87*). Each recording averaged as many presentations as fit its recording time. Acoustic outputs modeled Etymotic ER-10X pressure microphone self-noise (tabulated Rev C p. 41 curve, −17 dB SPL at 1 kHz) and Microflown PU Mini velocity noise, with randomized 0.3 dB gain and 1° phase calibration error assigned to the velocity channel. Recording times are computed at this probe self-noise floor with the injected physiological perturbations; in situ they scale with the ear-canal noise floor that the first-in-human feasibility study measures.

##### Limit cycles below the stapedial reflex

We leverage Sub-Threshold Hopf Bifurcation Dynamics, in which local hair-cell feedback tunes sharply localized, largely independent cochlear modes to the edge of instability (*92, 93, 6*), to remain below the threshold of the involuntary stapedial acoustic reflex and to avoid cellular compressive saturation; the modality thereby maximizes the nonlinear biological gain of the Bragg-scattering lattice, achieving sub-cellular mechanical sensitivity below the stapedial reflex threshold; efferent and muscular activity otherwise alters human emissions (*94*).

##### Probe Operating Level and Compression Bounds

The structural imaging chirps of the exact-scattering reconstruction were delivered at 25 dB SPL, so that prestin saturation does not distort the phase of the backscattered wavefield. Across the level ladder, compression of the partition is negligible from 15 to 25 dB SPL and reaches 3.6 to 66 percent at 35 dB SPL (8.6 to 20 percent at the base, 16 to 66 percent in the middle turn and 3.6 to 5.7 percent at the apex). Probing at 25 rather than 35 dB SPL coarsens two-point resolution about 1.33-fold, the trade-off for confining the partition to its linear regime; the DELTA development bank of the exact-scattering reconstruction holds 146 recordings at 25 dB SPL, and its sealed bank 480 ears on 12 builds, all at 25 dB SPL. The multi-level chirps of 35 to 65 dB SPL are kept for the compression slope that drives functional cellular cytometry and for the equalized second pass of the two-pass protocol (R1.4). Chirps stay at or below 65 dB SPL and clicks at or below 70 dB peSPL. The dispatcher reads the low-compression apex at 45 dB SPL, where the apical model error stays at or below 0.03 (3.6 to 5.7 percent at 35 dB SPL) and the center information bound falls from 116 to 12.1 µm at 4 s and from 29 to 3.8 µm at 64 s.

##### Middle-Ear Deconvolution and Baseline Normalization

In-canal wave separation evaluated forward and backward components using *P*^±^(*t*) = 0.5(*P*(*t*) ± *ZU*(*t*)), where characteristic impedance *Z* was fitted via least squares of *p* = *Z* · *v* during initial stimulus onset prior to cochlear reflection arrival, absorbing inter-sensor gain mismatch. With a reflecting probe, the CWT probe reflectance was calibrated per recording across 25 Hz to 20 kHz, restoring the incident drive to a median difference of 0.00 dB (extremes ±0.03 dB).

To challenge the inversion against severe conductive impairment, middle-ear pathology was modeled by an added stiffness of Δ*k* = 1000 N/m (1250 N/m total), reflecting the 1000 to 2500 N/m quasi-static stiffness range documented by 3-axis optical force sensor measurements in stiffened human temporal bones (*65*). The middle-ear operator was measured acoustically for the clinical instrument and optically as the validation comparator.

Acoustic route (clinical instrument). Wideband tympanometry was modeled as a probe-only sweep of seven static ear-canal pressure steps recorded with the same CWT probe. The sweep returns the middle-ear peak pressure, the ear-canal volume and the middle-ear resonance (355 to 388 Hz), and its plane-mode middle-ear tables were locked for the deconvolution. In-canal acoustic inversion without the pressure sweep served as the CWT probe-only comparator. In the all-acoustic differential and rheometry protocol, the tympanic reference plane τ of each visit is scanned from the baseline canal geometry to minimize the two-port inversion residual, which separates retrotympanic fluid mass from viscoelastic damping without optical umbo velocity measurement. Third mobile windows (0.5 and 2.0 mm² ideal pressure-release defects) are separated from stapedial fixation and sensorineural loss with the gated early time-domain wavefield (0 to 3 ms) and the mid-band reflection attenuation in a 4 s acquisition referenced to the ear’s own baseline. Cardiac-locked stapedial stiffness and intracochlear gain pulsations are verified by dual-gate detection, which requires statistical exceedance over beat-shifted surrogates of the same recording and a three-template residual within the probe noise floor.

Optical route (validation comparator). Non-contact laser Doppler vibrometry (LDV) tracking of umbo velocity (*v*_umbo_) was modeled at 100 kHz. Eardrum acoustic impedance was computed as canal pressure divided by *v*_umbo_, with the laser establishing canal travel time and effective eardrum area. Ossicular stiffness, damping, and mass were estimated through linear least squares against normal baseline mechanics as an impedance added in series at the eardrum plane.

Deconvolution was executed via a two-pass adaptive protocol. In Pass 1, the middle-ear measurement (the wideband tympanometry tables or umbo LDV) and ear-canal vector acoustics characterized the forward middle-ear transfer matrix (T_ME_), determining the frequency-dependent conductive insertion loss Δ*L*(*ω*). In Pass 2, the acoustic stimulus ladder was adaptively equalized: the acoustic stimulus was presented at *P*_comp_(*ω*) = *P*_0_(*ω*) · 10^Δ*L*(*ω*)/20^ (adjustments ranging from −2.6 to +9.7 dB across frequencies, locked to within 0.4 dB of target stapes excitation). This ensured that the sound pressure delivered to the stapes footplate engaged the nonlinear operating window of outer-hair-cell prestin feedback. The transfer matrix was then inverted inward 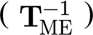, recovering stapes velocity from 0.2 to 4.0 kHz and footplate pressure up to 8.0 kHz without middle-ear reverberation artifacts. Longitudinal session drift was normalized using a delay offset (searched over ±20 µs) and a degree-2 complex frequency polynomial gain alignment across the high-frequency band against the baseline recording.

#### CWT Reader Engine

##### Wavefield Inversion and Blinded Benchmark Evaluation Protocols

Wavefield inversion was implemented in the CWT Reader Engine under the Anti-Inverse Crime Firewall. The back-projection and session solvers share no code or matrices with CWT-Auris, whereas the exact-scattering solver uses its linearized partition operators. Benchmark evaluations comprised Benchmark 1 (clicks against a shared healthy template; *N* = 80 ears, 160 multi-level signals) and Benchmark 2 (session protocol against the ear’s own baseline; *N* = 80 ears, 800 signals, each ear with its own canal length of 23 to 27 mm and the CWT probe re-seated by up to ±1.5 mm between visits), sealed with SHA-256 manifests. The CWT Reader Engine executed back-projection, the adjoint of the forward operator (*49, 95*), on the Greenwood (1990) map (*55*) (*A* = 165.4, *a* = 2.1, *k* = 0.88): Σ_*n*_ Δ*R*(*ω*) *W*(*s*, *ω*) exp(*inω*/*f*_c_(*s*)) across return periods *n*, with *W*(*s*, *ω*) a unit-area Gaussian around *f*_c_(*s*). Lesion half-widths and survival fractions were matched to a two-wave Wentzel-Kramers-Brillouin scattering dictionary (*96*) over 12.2 to 19.4 mm across six acoustic features. Blinded scoring verified cryptographic seals before unlocking ground-truth files, and each mode of the CWT Reader Engine was scored once (fig. S13). Localization performance was evaluated using a 2.0 mm acceptance radius, with a supplementary localization criterion evaluated at a 1.0 mm radius. The scattering physics and the back-projection dictionary were fixed once on the reference anatomy; each new ear passed through an automated patient-specific calibration step (per-ear level-ladder normalization and tonotopic place stretch) that accounts for its duct length and middle-ear input impedance. This architecture localized 80% of lesions (169 of 210) on the sealed held-out cohort of 312 signals.

##### Exact Low-Rank Scattering Inversion (Woodbury Operator)

Let **A**_0_(*ω*) be the unperturbed discretized partition matrix of the cochlear model at angular frequency *ω*, over *N* basilar-membrane sections. A lesion that changes outer-hair-cell activity alters the complex admittance of *M* contiguous sections (*M* much smaller than *N*), so that **A** = **A**_0_ + **U** Δ**Y V**^T^, where **U** and **V** (*N* × *M*) map the lesion segment onto the partition nodes. Rather than a first-order Born series, the exact perturbed response follows from the Woodbury matrix identity:

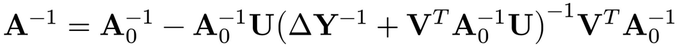

Each lesion then requires one *M* × *M* dense solve in addition to the unperturbed factorization, and the result agrees with direct solves of the perturbed matrix to 10^−15^. The CWT Reader Engine reproduces the exact solve within 7 times the rounding of the reference tables, and truncating the sensitivity kernel below 10^−4^ of the peak lesion depth bounds the added error at 8.8 × 10^−4^. Partition-width mismatch was tested on one build whose basilar membrane widens from 0.20 to 0.55 mm, read by the locked CWT Reader Engine without refitting. On that ear, against 0.10 to 0.50 mm in the CWT Reader Engine (a median 42 percent change in partition impedance and +7.5 dB of gain at 8 kHz), no false lesion appeared in four intact ears, and single lesions were found as one in 7 of 8 reads at 4 s and 5 of 8 at 64 s, placed 265 to 289 µm basal of truth (71 to 95 µm after duct-length correction); lesion pairs 0.30 mm apart were read as one (0 of 4), two-point resolution was 0.75 mm at 64 s, and scars were read as two lesions.

The exact-scattering reconstruction fits the ear’s change against its intact twin or its own earlier recording. For a lesion model with parameters **θ** (center, half-width and depth of each lesion), fitted by Levenberg-Marquardt, it minimizes the noise-weighted misfit

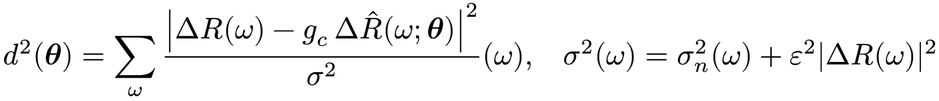

where *σ*_n_^2^ is the CWT probe noise variance of the difference and *ε* the model-error fraction (4 percent with the patient’s own anatomy, 20 percent across anatomies). Including the model-error term *ε* is both physically required and stable: at a signal-to-noise ratio of 200 to 390, wide pairs fail without it (0 to 1 of 8 at *ε* = 0) and resolve completely once it is active (8 of 8 at *ε* = 0.04 and 0.20), while cross-model 0.50 mm separation holds continuously across *ε* = 0.10 to 0.40 with 0 intact false detections. Among no lesion, one lesion, one stiffened lesion and two lesions, a model with Δ*k* more parameters is taken only when it lowers the misfit by more than the information penalty

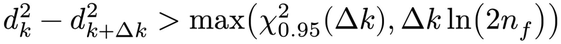

with *n*_f_ the number of complex data in the reading window, so the penalty is never weaker than the likelihood-ratio threshold.

##### Two-Point Resolution Derivation

Two equal Gaussian lesions of 0.1 mm half-width at *c* ± *δ*/2 count as resolved when no single lesion (any center, width and depth) fits their echo within the noise, by the likelihood-ratio criterion *d*^2^ > *χ*^2^_0.95_(3), with the noise whitened by the calibrated Etymotic ER-10X pressure-microphone self-noise. The whitened distance follows from the Fisher information of the backscattered wavefield and grows asymptotically as the eighth power of the separation for separations well below the lesion width (local exponent 7.4 at 0.050 to 0.0625 mm and 4.8 at 0.10 to 0.15 mm, read post hoc), scaled by the squared amplitude signal-to-noise ratio (SNR):

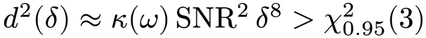

The smallest resolved separation therefore scales inversely with the fourth root of the signal-to-noise ratio, and since the amplitude signal-to-noise ratio grows as the square root of the recording time *T*,

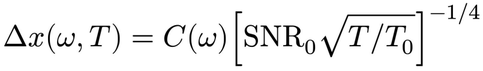

with *C*(*ω*) a local constant of the waveguide; a sixteen-fold increase in averaging improves resolution by about 30 percent. Halving the resolvable separation therefore takes 256 times the recording, the statistical resolution limit known from optical imaging (*97*), so resolution improves through targeted stimuli rather than longer averaging. Over 12 OpenEar builds at 35 dB SPL, from the pressure channel with the band to 8 kHz and losses of 30 and 70 percent, the ceiling is 55 to 68 µm in the middle turn (signal-to-noise ratio 305; 39 to 48 µm at 64 s), 120 to 149 µm at the base (signal-to-noise ratio 10; 84 to 104 µm at 64 s) and 139 to 174 µm at the apex (signal-to-noise ratio 11; 98 to 121 µm at 64 s). These are same-model ceilings, with the model ear known. The Cramér-Rao bound on a single lesion center is 0.19 µm in the middle turn and 5.2 and 4.6 µm at the base and apex. A pair 1 µm apart is fitted by one lesion of twice the depth on every build, confirming that the parameter fit alone does not generate resolution.

##### Forward Audiogram Modeling, Cellular Cytometry, and Electrocochleographic Inner-Hair-Cell Census

Inferred behavioral audiograms were computed from physical damage profiles projected onto third-octave basilar-membrane excitation shifts, evaluating threshold shift relative to an intact ear as the fall of the largest basilar-membrane motion, wherever it occurs, on a model ear of the other anatomical build (Fig. 2). The forward operator was calibrated against 160 time-domain neural computations (4 ears, 5 frequencies, 8 levels) and 28 refinement computations (4 points, 7 levels in 2 dB steps) using a 20 spikes/s neural threshold criterion in high-spontaneous-rate fibers. Outer hair cells lost were counted as *N_loss_=∫ρ(s)[1 – q(s)]ds* and active outer-hair-cell counts as *N_active_ = 400∫ q(s) ds* per zone, with fractional shortfall evaluated between serial visits. The linear density factor of 400 cells/mm accounts for the human-specific 4-row outer hair cell distribution documented across gestation and adulthood (*31, 32*), distinguishing human cellular counting from 3-row rodent models (300 cells/mm). Inner-hair-cell census modeling estimated zonal survival fractions from computed 20 ms tone-burst round-window summating potential amplitudes (0.5 to 8 kHz at 60, 75, 90 dB SPL, read over the 5 to 18 ms plateau) through bounded linear least squares, constrained by the corresponding outer-hair-cell mechanical map, with electrode lead-field parameters (*λ* of 2.5, 3.5, 5.0, 7.0 or 10.0 mm) selected via cochlear microphonic tracking and a density of 100 inner hair cells per mm.

##### Cell counts and the density model

The outer-hair-cell count is a functional census derived from a survival-density model, as is standard for in vivo diagnostics: an audiogram does not count hair cells, magnetic resonance imaging (MRI) does not count myelin sheaths, and dual-energy X-ray absorptiometry does not count trabeculae. The dependence on the density assumption was tested directly: an unmodeled ±15 percent density gradient moved an ear’s total count by at most 0.9 percent and a zone’s count by a median of 7.9 percent. Blind, the best reader for each lesion kind counted working outer hair cells in the middle turn to 5 to 10 percent, and the locked census reader classified 24 of 24 intact first visits as intact.

##### Fusion CWT-CT coordinate frame and partition ribbon

To anchor the functional wavefield to the surgical field, Fusion CWT-CT establishes a deterministic coordinate bridge at the round window niche. Tracking the centroid of the cochlear lumen through the basal turn demonstrated that metric arc length increases strictly monotonically with angular insertion (d*s*/d*θ* of at least 0.023 mm per degree over 90 to 270 degrees of the basal turn) across 19 of 23 evaluated human temporal bones; in the remaining four specimens, automated trajectory initiation was precluded because no segmented fluid lumen lay within 1.5 mm of the published round-window landmark.

Fusion CWT-CT scales the continuous 3D centerline to the individual duct length (*L*_BM_) and extrudes along it an anatomically grounded partition ribbon (0.20 to 0.55 mm width) that divides the segmented CT lumen into scala tympani and scala vestibuli compartments. Voxels intersecting this ribbon are populated with dual functional scalars: native characteristic frequency *f*_c_ (Hz) and local outer-hair-cell survival fraction *q*(*s*) (0.0 to 1.0). The specimen centerline is traced through the basal turn, where the projection is defined directly on the patient’s anatomy; beyond it the ribbon follows a generated duct model.

#### Virtual clinical trial

##### Regulatory Virtual Clinical Trial Framework and Credibility Verification

The verification, validation, and uncertainty quantification architecture of this study was conducted on high-resolution human temporal-bone anatomies from cone-beam CT and optical micro-slicing coupled with biophysical cochlear models. It was structured around the eight credibility evidence categories of the US Food and Drug Administration (FDA) 2023 Final Guidance Assessing the Credibility of Computational Modeling and Simulation in Medical Device Submissions, the virtual clinical trial framework of the FDA Center for Devices and Radiological Health (CDRH) Division of Imaging, Diagnostics, and Software Reliability Virtual Imaging Clinical Trials for Regulatory Evaluation (VICTRE) study (*13*), and the Good Simulation Practice (GSP) consensus (*60*). The question of interest is whether the locked CWT Reader Engine recovers outer-hair-cell lesion place, spatial width and survival depth from ear-canal acoustic vector recordings alone, on anatomies it has never seen, the decision that governs entry into the first-in-human feasibility study; the decision rules and margins were registered before the sealed reads (Table S19). For an in silico clinical trial, the FDA recommends two reports, one describing the model and the study results (*98*) and a separate credibility assessment (*22*); the Materials and Methods and the Supplementary Materials give the first, and this section with Table S20 and Table S21 the second. The context of use of CWT-Auris is to generate the virtual patient cohort and its CWT probe recordings, with sealed cellular ground truth, against which the locked CWT Reader Engine is scored. No other source of evidence supplies that ground truth, so model influence is high. The decision consequence is low: the decision is entry into an ear-canal study at sound levels of 25 to 70 dB SPL, and an incorrect decision yields an uninformative feasibility study with no added risk to a participant. Model risk is therefore medium, and credibility was assessed at that level (Table S21).

In assessing novel medical imaging modalities where internal tissue is locked within the densest bone of the human skeleton, an objective comparator requires both absolute geometric ground truth (control) and active biophysical fidelity (*99*). Because living human biopsy is fatal to hearing, ex vivo tissue lacks the endocochlear battery, and stem-cell organoids fail to recapitulate the 3D spiral waveguide (*10*), physical biological proxies are inherently compromised. Under the regulatory precedents established by FDA CDRH VICTRE (*13*) and the American Society of Mechanical Engineers (ASME) V&V 40 subcommittee (*100, 101*), an analytically and histologically validated anatomical digital phantom is the highest-fidelity ground-truth reference standard possible. The trial subjected the CWT Reader Engine to blind evaluation across six OpenEar donor geometries under calibrated hardware noise floors (Etymotic ER-10X and Microflown PU Mini), dynamic ±1.5 mm probe drift and physiological cardiorespiratory stress, and it thereby supplies the credibility evidence that the FDA 2023 guidance specifies for this context of use, establishing sub-millimeter diagnostic precision without relying on physically corrupted biological surrogates.

For the human inner ear, the endocochlear potential collapses within minutes of death, abolishing the cochlear amplifier that outer hair cells power and on which wavefield backscatter relies, and the otic capsule cannot be opened or histologically sectioned to count cellular loss without causing profound deafness; the cellular anatomy of the human organ of Corti is known from post-mortem specimens (*89, 53, 31, 32*). Stem-cell models do not close this gap: cochlear organoids grown from human pluripotent stem cells generate hair cells but lack the patterning of the snail-shaped cochlear organ (*10*), and with it the basilar-membrane stiffness gradient, the fluid-coupled traveling wave and the tonotopic organization which characterize the human cochlea. Human cochlear outer hair cells expressing prestin have been grown successfully in 3D stem-cell organoids (*10*). However, a major limitation of these organoids is imaging them, which requires destroying them (dissociating them for single-cell RNA sequencing, or opening them for patch-clamp electrophysiology) (*10*). CWT supplies exactly this missing coordinate system, a place along the cochlear spiral mapped to its characteristic frequency, against which the tonotopic engraftment of stem-cell and gene therapies can be followed in the living ear.

The trial protocol implemented the five stages of the VICTRE design. Virtual patients comprised the DELTA cochlea across two independent geometric representations (interpolated surface mesh and 62.6 µm isotropic label-volume segmentation; surface-based anatomical representations preserve thin structures more accurately than voxel models (*20*)), with each ear assigned an independent structural roughness seed, unique canal length (23.0 to 27.0 mm), and probe re-insertion drift (±1.5 mm) between serial visits. Pathology insertion comprised Gaussian outer-hair-cell survival dips defined by center location *s*, half-width *σ*, and central survival fraction *q*, alongside multi-focal lesions, sloping degenerations, and serial shortfall steps. Forward physics executed 3D potential-flow fluid coupling with perilymph Stokes dissipation, active OHC prestin feedback, middle-ear two-port mechanics, and sensor self-noise (Etymotic ER-10X pressure microphone and Microflown PU Mini particle-velocity sensor, scaled to *N*_avg_ = 1000 clicks, with 0.3 dB / 1° velocity calibration error). Reconstruction was performed by the CWT Reader Engine, locked before test set execution, under the Anti-Inverse Crime Firewall; its back-projection and session solvers share no code or matrices with CWT-Auris, whereas the exact-scattering solver uses its linearized partition operators. Automated scoring verified SHA-256 manifest seals before unlocking the ground truth.

Trial evaluation encompassed four test sets sealed behind the Anti-Inverse Crime Firewall (Table S22). Benchmark 1, the transient broadband click excitation condition, evaluated clicks at 50 and 70 dB peSPL against a shared healthy reference (*N* = 80 ears, 160 signals). Benchmark 2 evaluated the session protocol using multi-level chirps (35, 45, 55, 65 dB SPL), a pre-emphasized high-frequency sweep, and an intra-individual baseline recording under probe repositioning (*N* = 80 ears, 800 signals). Benchmark 3 evaluated a sealed census set for working outer-hair-cell counts (*N* = 24 ears, 7 visits each across middle and apical turns). Benchmark 4 evaluated the independent held-out anatomical cohort (*N* = 5 donor specimens, 312 signals). Case identifiers were shuffled, and scoring verified manifests prior to reading predictions. Predictive accuracy was evaluated subject by subject against individual ground truths, satisfying the subject-specific level of the GSP predictive accuracy taxonomy using virtual reference standards. Computational provenance records document software versions and SHA-256 hashes of computational inputs and outputs.

To bridge the theoretical framework to hardware realities, the virtual clinical trial incorporates a clinical motion and thermodynamic variance pipeline. The trial validated framework stability under dynamic probe seating variations (5 to 30 mm from the eardrum), intra-visit air temperature warming (32 to 37 °C), probe tilt variations up to 30°, and frame-by-frame continuous physiological noise including patient breathing, head drift, swallowing, and acoustic seal leaks, maintaining wavefield synthesis integrity to within 1%.

Credibility is established for a context of use under a risk-informed framework (*100, 22, 102*); the UVA/Padova simulator accepted in place of animal trials is a model of human glucose-insulin physiology (*15*). Human computational models predict clinical outcomes where no closed-form law exists: computed repolarization abnormalities predicted clinical pro-arrhythmic risk for all compounds tested with 89% accuracy, above animal models (*103*), and VICTRE generated its breast anatomy stochastically, with no parameter fitted to force agreement with the human trial it replicated (*13*). CWT rests on cochlear physics measured in living humans: reflection-source emissions (*8, 91*), their reflection origin at low levels (*28*), the phase separation of reflection and distortion (*104*) and millisecond emission delays (*105*).

The CWT Reader Engine recovers the longitudinal partition admittance seen by the traveling wave; the long-range fluid coupling of the three-dimensional cochlea reduces to that of a one-dimensional transmission line (*106*), so every micromechanical change reaches the ear canal through this admittance. The computational trial measures what no living-human method can, the cellular ground truth of every lesion. The first-in-human feasibility study measures what living ears provide and is falsifiable without biopsy against endpoints this trial already produces: the reconstructed audiogram against the measured pure-tone audiogram (2.6 dB median accuracy in the virtual trial), test-retest repeatability on the same ear, concordance with electrocochleography (Table S23, row 10) and the middle-ear operator against laser Doppler vibrometry of the umbo. Hardware fine-tuning and calibration during subsequent in situ human trials are standard translational engineering steps that build upon the physics this benchmark establishes.

##### Evidence from virtual clinical trials

The results come from a virtual clinical trial by design, following the VICTRE paradigm and ASME V&V 40, in which trials on virtual patients establish an algorithm’s performance and limits before human exposure. The trial series ran 2,928 sealed ears per trial with 30 readers per test and 0 exclusions, under clinical noise, probe reflection, patient motion and conductive pathology. It is backed by independent 3D verification, sensitivity to the form of the model and adversarial stress-testing across operational failure boundaries, in which the locked chain reproduced 200 of 200 recordings byte for byte. In situ human evaluation constitutes the planned first-in-human feasibility study by design.

Regulatory precedents follow the same design. Computational electromagnetic modeling across 2.4 million combinations of patient anatomy, body position and lead routing in 1.5 T scanners supplied the primary safety evidence for MR Conditional pacing systems, bounding the probability of a 0.5 V pacing-capture-threshold change below 1 in 70,000 for a chest scan (*14*). The UVA/Padova Type 1 diabetes simulator was accepted into FDA Device Master File MAF-1521 (*15, 16*) (Table S1).

##### Computational verification of held-out anatomies

All inverse methods, reference tables, severity dictionaries, spatial place corrections, and the Greenwood tonotopic map (scaled to a basilar-membrane length of 33.75 mm) were developed, calibrated, and locked exclusively on specimen DELTA. Five independent donor temporal bones from the OpenEar repository (ALPHA, basilar-membrane length 29.50 mm; EPSILON, 30.18 mm; ETA, 30.93 mm; GAMMA, 32.27 mm; ZETA, 29.52 mm) were held out to form an independent anatomical validation cohort. Because these specimens are derived from multimodal optical micro-slicing rather than extrapolated from a single idealized template, the held-out cohort injects true, sub-millimeter human anatomical variation, including realistic irregularities in the modiolus, scalae volumes, and ossicular dimensions (*11*), directly into the blinded test set. Each held-out specimen was reconstructed through the identical geometry pipeline, incorporating its native oval-window footplate area (ranging from 1.747 to 3.574 mm²) and section-stiffness calibration matching its Greenwood characteristic places. High-frequency grid independence at 8 kHz on the held-out specimens ranged from 0.8% (ALPHA) to 6.5% (ZETA), and the laser-channel eardrum-versus-lesion contrast reached 11.7% on GAMMA; no inverse algorithm, threshold or lookup table was modified for the held-out cohort. Specimens BETA (32.40 mm) and THETA (35.88 mm) were excluded at the forward-model freeze, before the CWT Reader Engine was run, because a click outlasted the decay limit once their cochleae were coupled to the lumped middle ear (Anatomical Acquisition, Discretization, and 3D Potential-Flow Solver).

Lesion profiles for the held-out cohort were defined on the reference anatomy and mapped to each donor membrane by relative basilar-membrane length (percentage duct length). Randomization seeds, ear-canal lengths (23.0 to 27.0 mm), probe re-insertion positioning drift (±1.5 mm), sound pressure levels, and sensor noise models were shared across specimens, with cases divided equally between smooth surface meshes and label-volume voxel segmentations. Each held-out specimen contributed 40 session-protocol ears (6 intact controls, 26 single-lesion, 8 dual-lesion), 12 laser-channel ears (10 featuring a five-fold eardrum stiffness increase), 12 adaptive-loop ears, and 12 cellular-census ears. All held-out signals were merged into a single benchmark bank sealed behind the Anti-Inverse Crime Firewall, the held-out anatomical validation cohort. The CWT Reader Engine executed single-pass evaluation on the sealed bank without refitting, writing predicted lesion locations to a blinded prediction manifest. Automated scoring verified manifest cryptographic seals before reading truth files, evaluating errors in characteristic frequency, physical millimeters on the donor membrane, and unscaled reference-anatomy millimeters to quantify length-mismatch bias.

##### Spaceflight-associated neuro-ocular syndrome trial

Spaceflight-associated neuro-ocular syndrome (SANS), manifesting as optic disc edema, globe flattening, and hyperopic shifts, is a major operational health risk in long-duration spaceflight. SANS is hypothesized to stem from microgravity cephalad fluid shifts that abolish diurnal hydrostatic variations, producing chronic mild elevations in intracranial pressure (ICP, 0.5 to 6.0 mmHg) and altering the translaminar pressure gradient across the optic nerve. Direct inflight measurement via lumbar puncture or intraparenchymal telemetry is prohibited in healthy astronauts due to severe surgical risk and microgravity anatomical distortion (*107*). Models of the optic nerve head take cerebrospinal fluid pressure as an input that is usually obtained by lumbar puncture (*108*); CWT reads that pressure at the stapes footplate, through the cochlear aqueduct, from the ear canal.

To resolve this, NASA’s Fluid Shifts trial (*109, 107*) deployed click-evoked otoacoustic emissions (OAEs) to track stapedial phase shifts. However, OAEs encountered fundamental biophysical limitations: they could not distinguish cranial perilymph loading from spaceflight middle-ear pressure shifts (attributing a 9.0° lower body negative pressure [LBNP] phase shift to middle-ear tension rather than ICP), incurred substantial data attrition from International Space Station (ISS) ambient acoustic noise (SNR < 6 dB exclusions), and suffered severe baseline drift from probe repositioning.

To overcome these limitations, we ran two virtual cohorts on 3D human temporal-bone geometries from cone-beam CT and optical micro-slicing. In the first, perilymph-cerebrospinal fluid hydrodynamic continuity through the cochlear aqueduct was coupled to the stapedial annular ligament, scaling its stiffness from ×0.70 to ×6.50, and 116 virtual subjects on 29 bones received 2,320 sealed follow-up exams with true intracranial pressure changes of −6.0 to 28.0 mmHg (mean absolute error 5.9 mmHg with the population curve). After each person’s own calibration the median absolute error is 0.52 mmHg (at most 1.65 mmHg on 26 of 29 bones), and a true pressure of 20 mmHg or more is detected with an area under the receiver operating characteristic curve (AUC) of 0.902 from the population curve and 0.978 after calibration. With calibration, a 13.3 s null exam spreads by 0.02 mmHg (at most 1 mmHg on 28 of 29 bones), canal air at 32 °C moves the read by 0.68 mmHg and a 5 percent efferent change by 1.15 mmHg, and a −100 daPa middle-ear pressure moves it by a median −2.43 mmHg, so the intracranial pressure read is specified with the middle-ear state measured beside it. Frames synthesized from the quasi-static ligament grid match direct runs with the ligament moving to a median 0.0014 to 0.0044 percent per frame (largest 0.10 percent). In the second, 60 lesions and 12 intact ears were read in each cabin and atmosphere state. A dedicated stapes force track integrated cranial back-pressure monolithically.

The solver was challenged with extreme spaceflight boundary conditions: 72 dB(A) continuous ISS cabin noise through a foam eartip, hypobaric cabins (101.3, 70.3, 56.5 kPa), −100 daPa middle-ear pressure, and ±1.5 mm probe re-seating drift. A middle-ear deconvolution operator, measured by wideband tympanometry and validated against umbo laser vibrometry, and forward-pressure calibration were applied to mathematically decouple stapes impedance from tympanic and canal artifacts.

#### Targeted Acoustic Wavefield Focusing and Bio-Actuation Methods

##### Targeted Acoustic Wavefield Focusing

The Targeted Acoustic Wavefield Focusing (TAWF) stimulus is the forward operator run in reverse. For a target section *k*, a 100 µs click at 20 dB peSPL was delivered at the CWT probe of the model ear and the velocity of section *k* was recorded for 40 ms; that record, played from its end to its start, was the ear-canal pressure waveform. Each stimulus was scaled to the energy of a reference logarithmic chirp (0.1 to 10 kHz, 20 ms) whose root mean square over its 20 ms sets the stated level in dB SPL, and run in the nonlinear time-domain engine with the ear’s canal and middle ear; the comparison tone was a 20 ms burst at the target’s characteristic frequency. From the peak basilar-membrane velocity of every section were read the target’s velocity, the place of the largest velocity, the spot width at half maximum around that place, and the spill, the share of sections more than 1 mm from the target moving above half the target’s peak. The stimulus was computed on the ear’s own model (DELTA coarse build, targets *s*/*L* = 0.25, 0.45 and 0.70) and run at 30, 50 and 70 dB SPL, once with every stimulus at the chirp’s energy and once with every stimulus at the chirp’s peak ear-canal pressure. The full peak-velocity profile was stored, so every local maximum above half the largest was read and the place of the largest was refined by a quadratic fit across neighboring sections. For transport, the streaming speed along the duct was taken as *u*_2_(*x*) = (3/4)|*v*(*x*)|²/*c*(*x*) from each section’s peak velocity *v*, with *c* either the traveling wave’s local phase speed (2π*f*/*k* at the section’s characteristic frequency, *k* from the phase difference between neighboring sections of the stored velocity field) or 1500 m/s, and entered ∂*C*/∂*t* = *D* ∂²*C*/∂*x*² − ∂(*u*_2_*C*)/∂*x* − *k*_clear_*C* on the duct (explicit finite volumes, 50 µm cells, upwind advection) with *C* = 1 at the round window, zero flux at the apex, *k*_clear_ = 1.5 × 10^−4^ s^−1^, and *D* = 0.7 × 10^−9^ m²/s (dexamethasone) and 2.0 × 10^−11^ m²/s (an adeno-associated virus [AAV]-sized particle). The solver conserved mass to 2 × 10^−16^, matched the analytic diffusion profile to 2.3 × 10^−5^, and changed by under 1 percent when the cells were halved. Exposure was computed from the ear-canal stimulus as played: A- and C-weighted levels by the closed forms of IEC 61672-1, the A-weighted equivalent continuous level (L_Aeq_) over a 10 min session, its 8 h normalization (L_EX,8h_), the C-weighted peak, the ISO 1999 onset levels of noise-induced threshold shift, and a heating bound from the acoustic power entering the ear (the mean of ear-canal pressure times volume velocity) dissipated in a 2 mm sphere (thermal conductivity 0.6 W/(m K)); a 1 kHz tone at 94 dB SPL returned 94.00 dB(A). The three-dimensional middle-ear check played the basal TAWF waveform through a locked copy of the full DELTA reference ear, which first reproduced its recorded 70 dB click response byte for byte.

##### High-intensity acoustic streaming and three-dimensional transport

To test whether higher sound pressures overcome round-window diffusion limits, apical TAWF (23.50 mm target) was extended from 70 to 100 dB SPL under continuous and pulsed (1 and 25 per second) playback. One-dimensional advection-diffusion-clearance along the duct used the acoustic streaming speed *u*_2_(*x*) = (3/4)|*v*(*x*)|²/*c*(*x*), driven by the computed basilar-membrane velocity *v*(*x*) and the local traveling-wave phase speed *c*(*x*), for AAV-sized particles (*D* = 2.0 × 10^−11^ m²/s) and dexamethasone (*D* = 0.7 × 10^−9^ m²/s; clearance 1.5 × 10^−4^ s^−1^). Acoustic safety was evaluated against 8 h normalized equivalent levels (L_EX,8h_), C-weighted peak pressure, ISO 1999 noise-induced threshold shift and steady-state heating. To evaluate recirculation in the closed duct, three-dimensional steady Stokes flow was solved on the DELTA fluid domain under Nyborg boundary slip at the basilar membrane for 70 to 100 dB SPL apical drive, reporting the axial extent of the largest connected streaming cell (above 10 percent of the peak), the peak streaming speed, the local Péclet number and the 24 h target solute exposure relative to diffusion alone, with a mesh-halving check on a 2 mm stretch at the target.

##### Electrical current-spread and mechanosensitive channel bounds

To bound TAWF against neural modulation, electrical fields of a cochlear implant were solved on a full-head finite-element mesh coupled to the PHAST+ auditory-nerve model, evaluating independent spectral channels at 75 percent of the dynamic range with and without coupled acoustic strain (γ from 10^−9^ to 10^−1^). Separately, peak basilar-membrane tension from wall shear, and acoustic radiation force on a neuron-sized cell, were evaluated up to 100 dB SPL and compared with published half-activation tensions for Piezo1 (1.4 mN/m) and MscL (6 mN/m for the engineered V23T channel; 10 mN/m for the wild type).

## Supplementary Text

### Section S1. Clinical Motivation, Imaging Context, and Physical Contrast

#### The clinical need for cochlear imaging

Auditory perception is fundamental to human communication, cognitive vitality, and psychosocial development across the lifespan, from neonatal language acquisition to healthy aging and longevity. At the core of this sensory capacity lies the inner ear, an exquisitely sensitive physiological system directly coupled to the central nervous system through the hydrodynamic continuity of endolymph, perilymph, and cerebrospinal fluid. Because the cochlea possesses one of the highest metabolic demands in the human body, its microvascular and cellular integrity acts as an early indicator for systemic metabolic derangements, microangiopathies, and neurodegenerative decline, as well as congenital hearing defects in newborns, syndromic and non-syndromic genetic deafness, and rare inherited disorders that otherwise evade detection.

Hearing loss costs up to 133 billion US dollars annually in the United States and nearly a trillion dollars worldwide (*4*). Objective functional imaging for the cochlea is critically needed across clinical medicine and translational science, as it provides the measurement foundation to titrate ototoxic chemotherapy, mitigate occupational and military acoustic trauma, monitor vestibular schwannomas, guide atraumatic cochlear implant surgery to preserve neurosensory tissue, and evaluate emerging gene therapies, stem-cell regeneration, and longevity interventions. Currently, biological alternatives offer little relief. Imaging the cochlea ex vivo (*110, 111*) offers no intervention value for patients. While recent organ genesis developments offer the possibility to generate outer hair cells (*10*), these human pluripotent stem-cell organoids form unpatterned spherical cysts lacking the cochlear spiral geometry, basilar-membrane mechanics, tonotopic organization, and fluid-coupled traveling waves (*10*). Inner-ear regenerative therapies therefore lack a non-invasive coordinate system to track cellular engraftment, survival, or tissue repair along the cochlear duct over time (*32, 10*).

#### Current imaging of the human cochlea

For more than a century, clinical otology has been forced to diagnose the cellular dysfunction of hearing through the macroscopic, behavioral proxy of the pure-tone audiogram. Multiple studies that tried to image the inner cochlea have suffered from limitations: advanced deep-learning models applied to clinical temporal-bone CT predict postoperative hearing from middle-ear structures such as ossicular erosion and aeration (*112*), while the soft-tissue partition of the cochlea remains microscopically invisible to them. State-of-the-art stereoscopic mapping of the temporal bone reaches 0.05 to 0.13 mm reconstruction accuracy, but only in cadaveric temporal bones whose structures have been surgically exposed to direct line of sight (*113*). Synchrotron X-ray phase-contrast tomography (XPCT) of the human temporal bone must stay below the radiation dose at which gas bubbles form, and Reissner’s membrane has been found ruptured after imaging, most likely by bubble formation (*23*). This tissue destruction physically obliterates the partition’s micromechanics, which makes direct high-resolution radiographic imaging fundamentally incompatible with validating active cochlear amplification. Ex vivo, synchrotron XPCT and synchrotron radiation phase-contrast imaging (SR-PCI) resolve the internal anatomy of the cochlea only in excised cadaveric temporal bones (*114, 23*), and resolving the organ of Corti itself required decalcification, with osmium tetroxide staining for contrast (*23*).

Dynamic micro-optical coherence tomography records cellular structure and metabolic activity together: in freshly excised cochleae it separates intracellular motility in the 0.4 to 5.1 Hz band from static structure, captures metabolic transitions in as few as 6 frames over 375 ms, and shows metabolic arrest after formalin (*7*). Reaching the organ of Corti required piercing the otic capsule with a 28-gauge needle and widening the opening with forceps (*7*). Its authors note that the cochlea is highly sensitive to mechanical, chemical or thermal perturbation, that changes in perilymphatic pressure from leaks or fistula can impair hair cell function, and that heat itself activates the hair cell mechanotransduction apparatus, which calls for rapid imaging when laser light is used (*7*). CWT reads the viability of the organ of Corti without opening it: acoustic stimulation at 25 dB SPL for imaging and 35 to 65 dB SPL for the compression ladder enters through the oval window in 1 s per chirp and 3 to 4 s for the adaptive loop, deposits no laser heat and leaves the perilymphatic space closed, and the compression slope of the returning echo separates active tissue (median 0.100 dB/dB, at most 0.190 dB/dB) from linear tissue (1.000 dB/dB; a passive cochlea is separated by its echo level), and reversible motor silencing from permanent hair-bundle loss (Supplementary Materials).

#### Inverse problems solved from a boundary across fields

For a one-dimensional wave medium, the response measured at its boundary determines the medium uniquely (*115–118*), a principle that has recovered the layered Earth from seismic reflections (*119, 120, 49, 121*) and the shape of the vocal tract from acoustics at the lips (*122*). Geology extended it to global seismic tomography of the Earth’s mantle (*123*), and joint inversion fuses several physical measurements into one subsurface image (*124, 125*). Helioseismology images the interior and far side of the Sun from oscillations at its surface (*126–129*), and asteroseismology reads the interior physics of distant stars from their oscillation frequencies (*130*). Engineering inspects structures it cannot cut open in the same way: guided ultrasonic waves locate damage inside aerospace structures (*131*), acoustic surface waves measure surface cracks in ceramics (*132*), scanning acoustic microscopy (*133, 134*) images flaws beneath the encapsulant of microchips without decapsulation (*135, 136*), and atomic force acoustic microscopy carries acoustic imaging to the resolution of an atomic force microscope tip (*137*). In synchrotron spectral imaging, a digital twin sets the acquisition so that radiosensitive samples are imaged below their damage threshold (*138*). Atmospheric radar images the clear air through Bragg backscatter from sub-wavelength turbulent irregularities (*139, 140*), wavefront shaping focuses light through opaque disordered media (*141, 142*), intermodulation radar images nonlinear targets (*143–145*), and metamaterial apertures form computational images (*146*). In medicine, quantitative ultrasound and optical coherence angiography inverted the corrupting nuisance of coherent speckle into cellular and microvascular functional imaging (*147, 148*), and computational fluid dynamics on coronary CT angiography computes fractional flow reserve without an intracoronary pressure wire (*90, 149*), validated against the invasive measurement in a blinded multicenter trial (*18*). CWT executes this tomographic leap for the human inner ear: it reads the organ of Corti by inverse scattering from its boundary, the ear canal, and leverages the cochlea’s intrinsic structural “noise” to encode its spatial landscape.

#### Cochlear models and the chain from ear canal to evoked potential

Three-dimensional active cochlear mechanics named coupling to realistic middle- and outer-ear models, together with the otoacoustic emissions they produce, as its next step (*96*), and cochlear modeling named measured geometry as its missing input and the prediction of hearing defects in the damaged human cochlea as its clinical goal (*88*). The most detailed passive three-dimensional fluid-structure model of the human cochlea, with viscous perilymph and an anisotropic basilar membrane, names active outer-hair-cell mechanics as its next step (*73*). Published cochlear and ear models each cover part of the chain from ear canal to evoked potential: one-dimensional transmission lines with a neural stage, neural-network surrogates, passive three-dimensional fluid-structure models, blast-transmission models and structural-lesion models (Table S18).

#### Coherent backscatter as imaging contrast

An idealized, impedance-matched cochlear transmission line is blind to boundary reconstruction: it absorbs the forward-traveling wave without reflection and offers no internal contrast. Each ear’s own pattern is stable enough to serve as its own reference: against its own earlier recording a lesion stands out in 6 of 6 ears, and with its own baseline the exact-scattering reconstruction finds 68 of 68 single middle-turn lesions on the sealed bank, places them to a median 3 to 7 µm and returns no false answer in 96 intact-ear reads. This mirrors super-resolution localization microscopy, in which diffraction-limited fluorophores are localized to a few nanometers through a fit of the point-spread function, within the Cramér-Rao bound (*29, 150*).

This strategy mirrors the robust dictionary-matching paradigms of quantitative MRI and optical coherence angiography. Moreover, CWT derives spatial coordinates dynamically from wavefield phase gradients, untethering functional imaging from the anatomical inaccuracies and rigid assumptions of static tonotopic maps, so that cochlear mechanics are mapped in their true, patient-specific physical space. CWT maps this transition, capturing the collapse of nonlinear compression (from an active slope of at most 0.190 dB/dB, median 0.100, to a linear 1.000 dB/ dB) while tracking Hopf limit-cycle ringing triggered at steep cellular edges. In dead zones the tomograph mathematically exploits the passive flatline and the heightened boundary scattering as precise diagnostic coordinates. For cochlear implantation and regenerative medicine, this targeted absence of active mechanics provides the structural contrast required to delineate and spare residual functional tissue.

The historical development of non-invasive tomography follows a recurring physical trajectory: a remotely observable boundary signal is discovered, its forward scattering physics is modeled, and finally, the mathematical inverse problem is formulated to reconstruct the internal organ (*47, 151, 152*). CT did not invent X-rays, and MRI did not invent nuclear magnetic resonance; their advances lay in formulating the spatial inverse problem from external boundary projections and in repurposing what was initially dismissed as spectral noise, such as magnetic field inhomogeneities, into a definitive spatial coordinate system. Astrophysics followed the same course when macroscopic magnetic fields were understood to be generated by microscopic turbulence that had initially been dismissed as mathematical noise.

#### Cochlear echoes separate active from passive tissue

Active prestin-driven outer-hair-cell amplification makes the echo grow at most 0.190 dB per dB in active ears, against exactly 1.000 dB per dB in a linear copy (mold, replica or playback), with 0 of 240 ladders overlapping (120 active against 120 linear) at every noise level from 0 to 10 times the CWT probe noise floor; a passive (dead) cochlea overlaps the active one on slope in 237 of 240 at 0.3 times the floor and is caught by its echo level instead (−103.0 against −23.2 dB).

#### Acoustic backscatter resolves early sensory degeneration at a two-percent cellular horizon

Across 150 virtual ears and 150 sham ears, a 2.0% diffuse reduction in OHC gain shifted the backscattered emission spectrum by −5.97 dB. Across *n* = 1,000 virtual patient ears, silencing 1.0% of total partition OHCs reduced the match to the ear’s own baseline profile from 84.3% (843 of 1,000 ears; 95% confidence interval (CI), 81.9 to 86.4%) to 14.9% (149 of 1,000 ears; 95% CI, 12.7 to 17.3%; *P* < 10^−15^, paired two-tailed z-test). A 1 mm lesion with 70% OHC loss (about 2% of all OHCs) shifted auditory brainstem response wave V amplitude by 1.55 to 3.09% (up to 3.93% across places). A 2 percent diffuse loss of outer hair cells is detected in 100 percent of ears at the CWT probe noise floor with a mid-band chirp. Acoustic backscatter thereby isolates single-percent OHC functional impairment prior to macroscopic electrophysiological or audiometric threshold shifts.

Active biological amplification (*153–155*) operates as a highly nonlinear power-law compressor. Losing the first 10 percent of outer hair cells costs a disproportionate share of sensitivity, which explains why pure-tone audiometry severely conceals early cellular damage. The first 10 percent costs up to 23.5 dB, a third to two thirds of what losing 90 percent costs, while going on from 30 to 90 percent loss adds only 0.9 to 11.7 dB to the audiogram.

### Section S2. Verification, Biophysical Independence, and Regulatory Credibility

#### Verification and validation under ASME V&V 40 and the FDA credibility framework

Evaluation across the eight FDA credibility evidence categories confirmed the numerical rigor and physiological plausibility of CWT-Auris (Table S20); the diagnostic accuracy of the CWT Reader Engine is the outcome of the blinded trial (Table S19). Code verification (Category 1) established that the 3D potential-flow Laplace solver reproduces analytical rectangular duct flow within 0.04% error and plug-flow mass conservation to 10^−13^ residual. Model calibration (Category 2) locked passive basilar-membrane section stiffness to Greenwood characteristic places, prestin electromechanical power-law saturation to 0.33 dB per dB above 20 dB SPL, and far-field auditory brainstem response (ABR) latencies to clinical norms (Waves I, III, V at 1.50, 3.70, and 5.70 ms for 70 dB peSPL clicks). Validation against previously generated human temporal-bone bench data (Category 3) demonstrated that modeled stapes velocity per eardrum pressure matches the ASTM F2504 human temporal-bone normative band (0.05 to 0.14 mm/s per Pa at 250 to 2000 Hz). Calculation verification and uncertainty quantification (Category 8) showed basilar-membrane mesh convergence between 3,063 and 4,593 graded sections (peak gain within 0.07 dB, *Z*_coch_ within 2.6%), while time-domain time-stepping matched frequency-domain responses within −0.30 dB at 1 kHz. An independent full three-dimensional cochlear model matches CWT-Auris to within 1.8 × 10^−11^, with graphics processing unit and central processing unit calculations agreeing to better than 10^−12^.

As a biophysical sensitivity and uncertainty-quantification stress test of the CWT Reader Engine under ASME V&V 40, dead outer hair cells were also allowed to stiffen (dead-cell stiffening, one of six alternative cellular mechanisms tested: stiffening, added mass, tensegrity, lipid gating, parametric prestin and micro-rotation); the lesion echo then grows by +9.05 dB [8.59, 9.49] over classic physics on 252 sealed lesions on six specimens, and the locked classic reader finds 149 to 151 of them against 206 of 252 in classic ears. Classic physics and dead-cell stiffening both detect a 10 percent cell loss at the base and middle turn (20 percent at the apex) with zero false detections. Locked on classic physics, the CWT Reader Engine finds lesions under stable micro-rotation coupling as often as under classic physics (211 against 206 of 252 sealed lesions).

Because model roughness reflections are longer-delayed and weaker than human reference observations (Supplementary Results), the CWT Reader Engine was evaluated against an independent echo. On an independent full three-dimensional ear, whose middle ear is fitted to human norms and whose echo arrives 0.5 to 0.8 ms later than the engine’s, click lesions agreed with the engine on echo frequency within one 25 Hz bin and on echo strength within 15 percent, and the locked CWT Reader Engine localized the lesion 0.17 mm from the truth.

Sealed trial scorecards demonstrated high diagnostic performance across all four benchmark datasets. On Benchmark 1, the transient broadband click excitation condition against a shared template, back-projection inversion achieved an 81% overall lesion sensitivity (68 of 84 lesions found within 2 mm; median spatial error 0.30 mm) with 100% specificity (12 of 12 intact ears correctly identified as negative). On Benchmark 2 (session protocol with own-baseline under ±1.5 mm probe re-insertion drift), the CWT Reader Engine in session mode achieved an 82% overall sensitivity (69 of 84 lesions found; median spatial error 0.40 mm; 60 of 84 within 1 mm) with 100% specificity (12 of 12 intact ears correctly identified as negative) and 14 of 17 basal lesions (8 to 12 mm) localized. On Benchmark 3 (cellular motor census), the locked CWT Reader Engine counted working outer hair cells to within 14% (middle turn) and 9% (apex) for narrow lesions and 25% and 22% for paired lesions, while every intact first visit was counted as intact (24 of 24 in each region). On the held-out anatomical cohort (*N* = 5 donor specimens, 312 signals), utilizing per-ear baseline adaptation, the CWT Reader Engine in session mode found 169 of 210 lesions (80%; median error 0.079 octave) and returned no false detection in 22 of 30 intact ears, reducing false detections from 329 to 61; on the same 400 ears read by both readers, adaptation lowered false detections from 682 to 132 and lesions found from 344 to 302 of 420. The arm with LDV middle-ear deconvolution found 19 of 20 lesions (median error 0.062 octave) and returned no false detection in 25 of 40 intact ears. On its own sealed bank (480 ears on 12 builds, answered once), the exact-scattering reconstruction separated middle-turn lesion pairs 0.30 mm apart (16 of 18 reads after 4 s, 18 of 18 after 64 s) with no false detection in 96 intact-ear reads, placed single middle-turn lesions to a median 7 µm after 4 s and 3 µm after 64 s, and through DELTA’s model on the eleven other builds separated pairs 0.50 mm apart and placed single lesions to 24 to 48 µm with no false detection in 88 intact-ear reads; back-projection on the same recordings placed single lesions to 0.05 to 0.44 mm and separated no pair (fig. S2; Table S5).

The credibility factors of ASME V&V 40 are assessed for CWT-Auris in Table S21. For a medium model risk, code verification to 10^−13^, calculation verification within 0.07 dB, agreement with human temporal-bone and living-ear data, and a blinded read on five held-out anatomies are adequate for the decision to enter the first-in-human feasibility study.

#### Physical gates across temporal bones

Six temporal bones pass the same 14 physical gates each; ALPHA and DELTA match in gain (43.0 and 46.1 dB at 8 kHz) and in ABR wave V (5.70 ms in both), and the same unchanged CWT Reader Engine reconstructs both anatomical builds of the sealed benchmark.

#### Emergent physiological phenomena of the CWT-Auris engine converging with independent experimental evidence

The CWT-Auris engine produced three physiological phenomena and revealed an anatomical correlate of tomographic accuracy, none of which had been explicitly targeted during calibration (Table 2). Mechanical calibration targeted single-tone cochlear behavior (place-frequency map, level reference and compression slope) and the velocity transfer of the umbo and stapes. No model term prescribes self-sustained oscillation, distortion products or eardrum mode shapes.

First, narrow, sharp-edged outer-hair-cell lesions produced sustained emissions after stimulation ended, and the emission frequency tracked lesion position. Every narrow-lesion ear tested emitted. All 22 ears were configurations on one specimen, built from a few base lesions displaced by 50 to 100 µm or varied in depth, width or pair separation. Nine ears with lesions of 90% loss, 14 to 15 mm from the base, were assessed under sensor noise (criterion ≥14.2 dB above noise after stimulus offset). They emitted at 2.3 to 2.5 kHz and 23 to 29 dB SPL after each of seven stimuli (63 of 63 recordings); the intact twins of identical anatomy emitted in none of 14 recordings. Thirteen ears with lesions of 30 to 70% loss at 9 and 15 mm were assessed noise-free, and all maintained emission amplitude within ±1% between 200 and 500 ms after stimulus offset.

Emission frequency shifted by −0.75 to −0.83 Hz/µm at 9 mm and −0.35 to −0.37 Hz/µm at 15 mm with the ear held fixed. It matched the growth frequency of the lesioned linear system within 25 Hz. In the configurations tested, emission occurred only at abrupt lesion boundaries: lesions with 2 mm edges did not emit, and no apical lesion emitted in any of six specimens (0 of 138). This pattern is consistent with the standing-wave account of spontaneous emissions (*40*) and with emissions found near discrete basal-turn hair-cell lesions in noise-exposed ears (*70*).

Second, standard two-tone stimulation (L1/L2 = 65/55 dB SPL, f2/f1 = 1.22) generated 2f1−f2 distortion products in 72 intact ears from six specimens, without distortion-specific calibration. At 2 and 4 kHz, simulated median levels were 2.1 and 8.5 dB SPL (interquartile ranges 1.4 to 5.0 and 3.6 to 11.5). Both exceeded the 95th-percentile thresholds of hearing-impaired ears reported by Gorga et al. (*41*) at the same stimulus parameters in 1,267 ears (−0.90 and 0.18 dB SPL). At 1 kHz the median (2.2 dB SPL) lay between the 5th percentile of normal-hearing ears (−12.05 dB SPL) and the 95th percentile of hearing-impaired ears (7.65 dB SPL). At 8 kHz the median (−27.3 dB SPL) fell below the 5th percentile of normal-hearing ears (−26.00 dB SPL). Distortion-product fine structure was 1.15 dB deep.

Third, the anatomically reconstructed tympanic membrane moved from nearly uniform, piston-like displacement to spatially complex vibration between 0.7 and 1.5 kHz. No modal pattern was prescribed, and the fit to umbo and stapes transfer constrained no spatial pattern. Phase dispersion across 0.1 mm measurement sites within 0.5 mm of the umbo stayed below 1° up to 432 Hz and rose to 11° at 846 Hz and 71° at 1479 Hz (one specimen, 40 frequencies from 0.1 to 8 kHz). This frequency course is qualitatively consistent with the transition observed by holography of human tympanic membranes (*42, 43*).

Finally, tomographic accuracy correlated with stapes footplate anatomy. In 240 simulated ears on six specimen anatomies (40 per specimen), a reader fitted on one specimen was applied unchanged. It produced more false detections on specimens with smaller footplates: 3 at 3.57 mm² and 98 at 1.75 mm². A false detection is a reported lesion more than 2 mm from any true lesion. Across the six specimens, Spearman ρ = −0.89 (exact two-sided permutation *P* = 0.033). Raising or lowering stimulus level by up to 6 dB did not remove these errors. Per-ear adaptation fits the healthy reference from each ear’s own recording. It was evaluated on a second sealed set, drawn with a different random seed from the same registered lesion distribution, probe-seating and noise models. Over the five held-out specimens each set held 210 lesions and 30 intact ears. Aggregate false detections were 61 with adaptation and 329 without (−81%). Intact ears free of false detections rose from 6 of 30 to 22 of 30, and 169 of 210 lesions were detected. Because the two simulation sets were generated independently, the observed difference cannot be isolated from between-set variation. A paired comparison resolved this: both locked readers answered the same two sealed sets (400 ears, 420 lesions and 60 intact ears on the five held-out specimens), and adaptation reduced false detections from 682 to 132 (81 percent fewer; 95 percent confidence intervals 74 to 83 percent and 79 to 87 percent in the two sets), raised intact ears free of false detections from 8 of 60 to 44 of 60 and lowered lesions found from 344 to 302 of 420 (McNemar *P* = 0.0004 and 0.016).

Lesion-edge emission and the tympanic-membrane modal transition corresponded qualitatively to independently documented observations. Distortion-product levels at 2 and 4 kHz exceeded the published 95th-percentile thresholds for hearing-impaired ears, whereas the median at 8 kHz fell below the fifth percentile of normal-hearing ears. The footplate correlate of tomographic accuracy is a within-model association.

#### Independence of the physics from the reconstruction

The independent full three-dimensional ear tests whether the engine’s simplified geometry produces the echo by itself. The 3D ear changes the fluid, the basilar membrane across its width, the eardrum, the ossicles, the round window and the footplate. It reproduces the engine to 1.8 × 10^−11^, and on a 3D ear whose middle ear is fitted to human norms (stapes response inside ASTM F2504 at 29 of 31 frequencies), the locked CWT Reader Engine localizes a lesion centered at 14.50 mm to 14.33 mm, 0.17 mm from the truth. That is verification of the solver. The physical formulations were evaluated independently through systematic alteration of the underlying mechanical assumptions.

In a dedicated test, the classic dead-cell mechanics was replaced by six other mechanisms (stiffening, added mass, tensegrity, lipid gating, parametric prestin and micro-rotation) while the CWT Reader Engine stayed locked. On 252 sealed lesions it finds 211 under stable micro-rotation coupling against 206 under classic physics; with stiffened dead cells the echo is 9.05 dB louder, and the locked reader finds 149 to 151 of these lesions. In a second test, stiffness under the lesion was moved from ×0.8 to ×1.5: detection moved from 120 of 183 lesions to 122 to 126 of 183, and the estimated centers moved at most 0.03 octave. CWT-Auris itself carries four separate routes to the same loss of gain: lost cells, uncoupled motors, detached transduction and strial loss. The relation between survival, gain and scattering is a family of mechanisms that was varied, not a single shared assumption. To test independence from the velocity-pole feedback law itself, the hair-cell saturation of DELTA was replaced with a first-order Boltzmann (tanh) law of displacement: without refitting, the locked exact-scattering reader found 85 against 84 percent of lesions at 25 dB SPL and 91.7 percent at the apex, with place-error ratios of 0.81 to 1.41 at 25 dB SPL and 1.46 to 1.96 at 35 to 45 dB SPL and 0 false detections in intact ears at 35 to 45 dB SPL. The partition operator is reciprocal: the adjoint field equals the forward field to 3.9 × 10^−14^ on six builds, and the cross-model 0.50 mm two-point separation holds across model-error weights ε of 0.10 to 0.40 with 0 false detections in intact ears.

The relation itself is measured in living human ears. Losing outer hair cells removes the cochlear amplifier, which is why otoacoustic emissions vanish, and it is the basis of every transient-evoked otoacoustic emission (TEOAE) and distortion-product otoacoustic emission (DPOAE) screener in clinical use. A local change in cochlear mechanics reflects the traveling wave back to the ear canal, the accepted mechanism of reflection emissions in humans (*27, 28*). The forward model’s hair-cell law is Zweig’s delayed stiffness with Verhulst’s nonlinearity, both fitted to human data (*62*). It reproduces human gain of 26.6 to 46.0 dB from 1 to 8 kHz, human compression of 0.33 dB/dB, and DPOAEs at human clinical levels from 1 to 4 kHz (at 2 and 4 kHz above the 95th percentile of hearing-impaired ears, at 8 kHz below the 5th percentile of normal-hearing ears).

CWT finds a lesion as a local break in the patient’s own growth with level, or against the patient’s own earlier visit. With no template, 16 of 20 lesions were found with no false detection in any intact ear; against the ear’s own earlier visit, 26 of 30 were found with no false detection, and on the sealed bank of the exact-scattering reconstruction, each ear read against its intact twin, 68 of 68 single middle-turn lesions were found with no false detection in 96 intact-ear reads. While CWT-Auris synthesized the benchmark cohorts, lesion identification was performed blindly from the backscattered wavefield. The CWT Reader Engine, calibrated exclusively on a single derivation anatomy, generalized to previously unencountered donor geometries.

CWT measures a property only active tissue has. A passive cochlea returns almost no echo (−103.0 dB against −23.2 dB for an active ear). A linear replica returns an echo (−12.1 dB) that grows at exactly 1.000 dB/dB, while every active ear grows at most 0.190 dB/dB, with no overlap across 240 ladders (120 active, 120 linear) at every noise level up to 10 times the CWT probe’s noise floor; the passive cochlea also grows at 1.000 dB/dB without noise, overlaps active ears on slope in 237 of 240 at 0.3 times the floor, and is identified by its echo level.

Under FDA VICTRE and ASME V&V 40, model-form sensitivity is followed by measurements on real ears. The first is complete; in situ human evaluation constitutes the planned first-in-human feasibility study by design.

#### The locked CWT Reader Engine under alternative cell-death models, model perturbations and an independent three-dimensional ear

The locked CWT Reader Engine was also tested against physics it was not built on. One such test is an independent full three-dimensional ear that changes the fluid, the basilar membrane across its width, the eardrum, the ossicles, the round window and the footplate (next section). With alternative cell-death models in place of the forward model’s own, on 252 sealed lesions dead-cell stiffening raised the lesion echo by 9.05 dB [8.59, 9.49], and the locked classic reader found 206 of 252 lesions in classic ears, 207 and 211 under lipid gating and stable micro-rotation, 149 to 151 under dead-cell stiffening and 108 with all four added features, with 46 of 66 intact ears silent in every mode except the last (6 of 66). With the readers and their calibration frozen, changes of the forward model’s own parameters on the 29-bone trial held in 9 of 19 cases (roughness ×0.5, ×2 and ×4, compression slope 0.3, activity −0.1, poles ×0.85 and ×1.15, viscosity ×0.5 and ×2) and did not hold in 10 (roughness ×8, compression slopes 0.2 and 0.5, knee shifts of ±5 and ±10 dB, and activity −0.2 to −0.4). Stiffness remodeling of 0.8 to 1.5 times beneath a lesion left detection at 122 to 126 of 183 ears and placement within 0.03 octave. A normal medial olivocochlear reflex altered detection in at most 2 of 24 lesions, an interleaved level ladder restored detection under a hyperactive reflex from 18 to 22 of 24 in development (on the sealed bench 42 of 48 with 5 of 12 intact ears silent, against 45 of 48 and 8 of 12 with the reflex off, and normal-reflex arms lost 1 to 7 of 48), and imaging at 25 dB SPL stays below the threshold of the stapedial acoustic reflex.

#### The middle ear of the three-dimensional reference ear

The independent three-dimensional ear carries a middle ear fitted to human norms, with stapes response inside ASTM F2504 at 29 of 31 frequencies, and the comparison marks 15 of 31 frequencies at which the engine’s middle ear lies outside those norms. The ASTM F2504 band is the grand mean of 13 cadaver-ear studies bounded by twice the standard deviation of the study means, which its authors read as 95 percent confidence limits around the population mean (*68*). Individual cadaver ears often fall outside it: of 11 ears used to test one implantable middle-ear device, only 6 fit the published band, and the authors widened it to accept marginal ears (*68*); against the widened band, 10 of 25 and 6 of 16 preparations qualified in later studies (*156, 157*). On this human-norm ear, the locked CWT Reader Engine localized a lesion centered at 14.50 mm to 14.33 mm, 0.17 mm from the truth and closer than on the engine itself (13.81 mm). The reconstruction therefore transfers to the more human middle ear.

#### Reflection delay and amplitude

Model roughness reflections are longer-delayed (21.7 to 36.1 periods against human 10.8 to 13.8) and weaker than human reference observations. With the pole factor at *k* = 1.00, the engine is more sharply tuned than the human cochlea (median Q_ERB_, characteristic frequency divided by equivalent rectangular bandwidth, over six specimens 17.7, 24.3, 27.7 and 47.9 at 1, 2, 4 and 8 kHz, against human 12.7, 15.6, 19.2 and 23.7). A uniform pole factor *k* = 0.94 brings Q_ERB_ to 12.7, 16.9, 16.5 and 19.0 and the stimulus-frequency emission delay at 4 kHz from 29.9 to 18.5 periods (human 18.4), with 33 of 64 rows inside the human band against 29 of 64. At human-matched tuning (*k* = 0.94), spontaneous boundary ringing falls to 10.8 percent of ears (52 of 480), leaving 89.2 percent readable while preserving sub-millimeter tomography: same-model 0.30 mm pairs split in 8 of 8 reads at 64 s (0 false detections in 48 intact reads), cross-model 0.50 mm pairs split in 10 of 10 reads (0 false detections in 44 intact reads), and single lesions place to 3 µm same-model and 40 µm (4 s) and 32 µm (64 s) across unseen anatomies, holding at 36 and 26 µm when *k* = 0.94 blocks read *k* = 1.00 ears (sloped 0.97 − 0.05*x* tuning likewise splits 5 of 5 cross-model 0.50 mm pairs and places singles to 34 and 14 µm). Two results bound the effect on the reconstruction. If dead cells stiffen, the lesion echo grows by 9.05 dB [8.59, 9.49] on 252 sealed lesions, so the classic forward model is the conservative case for echo amplitude; the locked classic reader nonetheless finds fewer of these louder lesions (149 to 151 of 252 against 206 of 252 in classic ears). When basilar-membrane mass was raised from 2.745 to 3.0 kg/m², changing dispersion, wave speed and delay, CWT’s AUC was unchanged at 0.940 while TEOAE and DPOAE fell by 0.04. CWT does not invert open-loop group delays from random roughness: it tracks the relative phase change produced by a focal admittance discontinuity, through level-ladder sweeps and the ear’s own baseline.

#### Ringing builds, model tones and reads that count ringing as failure

Three records separate numerical ringing from the model’s lesion tone. BETA and THETA lie outside the coupled-ear stability and click-decay gates on all three of their builds, and the place of their late ringing moved with the mesh (BETA from 2.5 to 8.2 mm and THETA from 8.9 to 7.1 mm between builds of one specimen); a dedicated test of whether this ringing behaves as a spontaneous otoacoustic emission found it numerical, so both specimens stayed out of the primary trial and entered the population trial only at their measured sizes on the reference duct. The lesion tone on DELTA is a property of the model: between coarse (11 µm) and production (7.3 µm) sections its frequency agreed within 0.12 percent, halving the solver tolerance left it unchanged to the digit, halving the time step (200 kHz) changed it by 0.00 Hz at 0.05 Hz resolution in every ear, and tapered 2 mm edges produced no tone. Counted per ear drawn, with every ear that rings scored as not read, the matched-anatomy reconstruction still separated middle-turn lesion pairs 0.30 mm apart (16 of 20 after 4 s and 18 of 20 after 64 s), whereas the cross-anatomy separation at 0.50 mm did not hold.

#### Model checks and clinical operating measurements

A single complex factor per frequency window leaves 14 to 93 percent of another build’s kernel unexplained, the remainder being specimen-specific structure from one 25 Hz frequency bin to the next, and with the ear’s own anatomy in the operator the same reader places single lesions to 3 to 7 µm. A patient-specific operator is therefore the regime for first-visit reads, built from lumen segmentation finer than 125 µm cone-beam CT (no cone-beam lumen passed the registered segmentation gate). A reader with no model locates 97 percent of middle-turn singles (26 µm) but splits 0 of 6 pairs 0.50 mm apart at 4 s, against 6 of 6 with the Woodbury inversion. The five-mode plate and the nonlinear time-domain Gauss-Newton refinement were evaluated post hoc on opened banks. With each build’s cochlear length supplied, exact-scattering reconstruction through the reference operator across 32 further builds places middle-turn single lesions to a median 13 µm (4 s) and 12 µm (64 s) and separates 0.30 and 0.50 mm pairs in 85 and 100 percent of reads after 64 s (47 µm on the 10 OpenEar shapes against 11 µm on the 22 scaled ducts at 4 s).

Wideband tympanometry through an instrumented eardrum needs a seal gap of 2 µm or less: 1 and 2 µm hold the tympanometric peak within 2.0 and 15.8 daPa of the sealed ear, 5 µm shifts it by 153 daPa, and an open 0.10 or 0.21 mm puncture flattens the tympanogram. Inner-hair-cell cytometry and synaptopathy screening run under the operating condition set in R1.2 (4,000 sweeps at 5 µV, matched anatomy or baseline; 3.9 and 5.5 cells at the round window and ear canal); a single canal visit classes 75 percent of inner-hair-cell-only and 73 percent of synapse-only ears correctly, the synapse class resting on a click action potential whose model nerve trace carries a resting-rate drift; electrical recording by electrocochleography (ECochG) carries the count, since an optically pumped magnetometer at its datasheet band does not resolve the inner-hair-cell signal. Because outer-hair-cell loss alone shifts ABR wave V latency by 99 to 354 µs in a noise-free re-read after scoring (the size of a central slowing of 50 to 175 µs per stage), CWT diagnostic inference is scoped to the middle ear and peripheral cochlea.

On an outside simulator (Verhulst 2018 mechanics), the session reader places lesions to 0.203 octave (0.92 mm) with answers on 20 of 20 intact ears and the exact reader finds 6 of 60 singles, so reads use the engine’s own forward model. Where steep basal cliffs ring, limit-cycle tracking holds within +0.19 to −0.31 µm of equivalent edge shift at 9 mm and +0.94 to −1.56 µm at 15 mm across annular-ligament stiffness of 0.80 to 1.30 times, with no mode hops, and specifies an absorbing probe tip and wideband tympanometry correction, since a ±20 percent change of eardrum stiffness moves the 15 mm tone over 3.9 µm and a reflecting probe at 20 to 30 mm by 4.4 µm. TAWF is bounded against electro-acoustic and neural actuation: in a validated three-dimensional cochlear-implant head model with 16 independent electrical channels of 22 contacts at 75 percent dynamic range, coupled acoustic strain (γ from 10^−9^ to 10^−1^) left the spatial spread unchanged, and acoustic fields up to 100 dB SPL generate at most 0.0021 mN/m of membrane tension, 666-fold below the Piezo1 activation tension (1.4 mN/m) and 2,854- to 4,757-fold below MscL, shifting the mean channel open probability by 2.0 × 10^−4^.

### Section S3. Scattering Theory, Spatial Resolution, and Lesion Morphology

#### First-order scattering in the active cochlea

Against the exact solution, the first-order echo is off by 18 percent to 25-fold at every place and every loss tested, and in time-domain recordings the lesion echo is 0.06 to 0.87 times the first-order prediction, already at 10 percent cellular loss.

#### Exact-scattering solve and calibration

The low-rank Woodbury solve of the perturbed partition agrees with direct solves to 10^−15^. The time-domain wavefield matches this exact solve within a factor of 0.95 to 0.97, and a single calibration factor of 0.961 + 0.011i, the median over nine single-lesion DELTA ears, leaves 1 to 4 percent. The factor follows from first principles: it is the Stokes boundary layer evaluated at the sound’s frequency rather than at each section’s own. With section-specific resonant-frequency Stokes wall shear and engine-consistent resting poles, the operator factor is 0.9997 to 1.0004 and the same-model forward-inverse mismatch is 0.05 to 0.9 percent (at most 0.1 percent for a linear ear). Across unseen anatomies the raw kernel mismatch is 0.6 to 1.3, set by the specimen’s 25 Hz bone fine structure, and the *ε* = 0.20 Woodbury fit absorbs it as a 26 to 97 µm place shift with intact-ear specificity kept. With the layer evaluated per section, as the time-domain engine does, the exact echo matches the time-domain echo to within 0.1 percent on 14 and 0.34 percent on 17 of 24 non-ringing DELTA single lesions (gain 0.9997 to 1.0004, phase within 0.04°), with 0.8 to 2.2 percent left for 0.1 mm lesions. With the engine’s resting poles in the operator as well, the error left after one factor per ear under compression at 15 to 25 dB SPL is 0.05 to 0.9 percent, against 2.5 to 3.6 percent with the reader’s operator (27 single lesions).

#### Stimulus protocols against broadband clicks

The transient broadband click excitation condition needs 160 s of recording (2,000 presentations), spreads a single lesion over a 6.61 mm point-spread envelope and places it with a +0.71 mm error (fig. S5). With 1 s of recording each, the band chirp and the scout place the lesion within 0.13 mm, five to six times closer. Two simultaneous chirps at a frequency ratio of 1.2 sharpen the image further: the response to a single lesion narrows from 2.2 to 2.4 mm in the echo to 0.6 to 0.8 mm in the two-chirp distortion response, and two lesions 1 mm apart are separated into two distinct peaks. On the sealed benchmarks of the reference anatomy, the session protocol matches the sensitivity of the transient broadband click excitation condition (69 against 68 of 84 lesions); targeted chirps gain in time and place, with 1 s against 160 s of recording and 0.13 mm against 0.71 mm. A 35 dB SPL apex-band chirp exceeded the registered 8 percent compression limit (9.6 percent) and was set aside, and the sealed acquisition pairs the broadband chirp with the apex-band chirp, both at 25 dB SPL (R1.1).

#### Resolution and localization precision

On the sealed bank, single lesions are placed to a median 3 to 7 µm and their half-widths to within 1 to 5 µm in the middle turn with the patient’s own anatomical model, and to 24 to 48 µm across anatomies; the edge of a ringing lesion is followed between visits through its tone, which falls 0.75 to 0.83 Hz per µm of shift at 9 mm and 0.35 to 0.37 Hz per µm at 15 mm with the ear held and is read under probe noise to 1 to 4 nm of equivalent shift in 4 s, for a lesion of unchanged width and depth. These are parametric localization precisions, distinct from two-point resolution in the Rayleigh or Abbe sense, which the same bank measures at 0.30 mm in the middle turn (0.50 mm across anatomies). Single-molecule localization microscopy works the same way: with a diffraction limit near 250 nm, individual fluorophores are localized to a few nanometers through a fit of the point-spread function, within the Cramér-Rao bound (*29, 150*). CWT is parametric inverse scattering, and its precision measures the information the phase-coherent returning wave carries about a boundary. The onset and margin of ototoxic or noise-induced hair-cell loss are exactly such boundary parameters. Two-point resolution was derived separately from the sensitivity kernel (Methods): its ceiling at 4 s is 55 to 68 µm in the middle turn, 120 to 149 µm at the base and 139 to 174 µm at the apex, and it improves as the fourth root of the signal-to-noise ratio.

#### The fourth-root resolution ceiling

The two-point resolution of CWT has a ceiling that scales as the inverse fourth root of the SNR (Δ*x* proportional to SNR^−1/4^; Methods). For two lesions of 0.1 mm half-width at 30 and 70 percent loss, the ceiling is 55 to 68 µm in the middle turn, where the signal-to-noise ratio is 305, and 120 to 149 µm at the base and 139 to 174 µm at the apex, where it is 10 and 11. Each section draws 82 to 87 percent of its Fisher information from the octave directly below its characteristic frequency, [0.5 *f*_c_, *f*_c_], on all six builds, so bandwidth above 8 kHz adds no resolution, and the lesion’s center, width and depth stay well conditioned (condition number 2 to 3) to 28 mm, so apical precision is set by echo level against the probe floor.

#### Resolution bounds and stimulus design

CWT images the organ of Corti at a theoretical two-point resolution ceiling, computed at 35 dB SPL, of 55 to 68 µm in the middle turn, 120 to 149 µm at the base and 139 to 174 µm at the apex (about 1.33 times wider at the 25 dB SPL imaging level) (Tables S2, S3 and S4), and on the sealed bank it separates lesion pairs 0.30 mm apart in the middle turn and, with the apex-band chirp, at the apex. The 25 dB SPL imaging level is the linear regime of the middle turn (information bound on the center 1.9 µm at 64 s), whereas the dispatcher reads the apex at 45 dB SPL, where the apical model error stays at or below 0.03 and the information bound on the center falls from 116 to 12.1 µm at 4 s and from 29 to 3.8 µm at 64 s (23 mm, DELTA).

For the exact-scattering reconstruction, 82 to 87 percent of the place information for a locus lies in the octave below its characteristic frequency on all six builds, so the imaging stimulus places its energy there: a chirp confined to the apex band (0.35 to 1.25 times the apical resonance) at 25 dB SPL, where the cochlea stays within 2.7 percent of linear, finds 81 of 94 single apical lesions on the sealed bank after 4 s (86 percent) and 93 of 94 after 64 s, placed to a median 5 µm.

#### The sealed 480-ear resolution bank

On the same 480-ear recordings with the same noise, back-projection found 53 to 57 of 68 single middle-turn lesions, placed them to 0.05 to 0.44 mm under a 2.1 to 3.4 mm hump and separated none of the lesion pairs from 0.05 to 1.0 mm in any turn. In the middle turn, single lesions are placed to a median 3 µm after 64 s and 7 µm after 4 s (19 and 49 µm at the 90th percentile, half-width error 1 and 5 µm) with each build’s own linearized operator read against its matched intact twin, a known-anatomy upper bound, and to 24 to 48 µm (89 to 179 µm at the 90th percentile) when the ear is read through DELTA’s operator without refitting, where lesion pairs separate at 0.50 mm per read. Across all drawn ears, with ringing ears scored as unread, matched-anatomy 0.30 mm pair separation holds (16 of 20 after 4 s and 18 of 20 after 64 s), whereas cross-anatomy 0.50 mm pair separation does not hold (6 of 12 ears drawn; 6 of 6 reads with ringing ears set aside) unless patient-specific duct length is supplied. Cross-anatomy error is set by cochlear shape rather than duct length: read through DELTA’s operator, single lesions are placed to 11 µm on builds that share DELTA’s duct shape at their own length and to 47 µm on other shapes, and with the ear’s own anatomy in the reader to 3 to 7 µm (middle turn, 11 and 47 µm after 4 s; at the apex after 64 s, 15 against 142 µm). No false lesion appeared in 96 intact-ear middle-turn reads at either recording time, nor in 88 intact-ear reads across anatomies; with the apex-band chirp, 5 of 96 intact apical reads returned one after 64 s and 8 of 96 after 4 s, and off-window focal strays appeared in 17 and 35 of 316 middle-turn reads after 4 and 64 s.

Read through DELTA’s operator with each build’s true length given, on 32 further temporal-bone builds (10 OpenEar shapes and 22 Wimmer builds of the reference duct scaled to each measured length) the exact-scattering reconstruction read 92 of 102 middle-turn single lesions as one after 4 s (median 13 µm) and placed them to 12 µm after 64 s, when 28 of 102 read as two; it separated middle-turn pairs 0.20, 0.30, 0.50 and 0.75 mm apart in 62, 85, 100 and 100 percent of reads after 64 s (25, 55, 75 and 83 percent after 4 s), read 81 of 114 apical singles after 64 s (median 27 µm) and 40 of 50 stiffened scars as one, with 3 strays in 768 intact-ear reads, all in the middle turn after 4 s (0 of 128 after 64 s).

Focal lesions with 0.4 mm Gaussian half-widths or 0.5 mm flat-top edges are detected at 100 percent sensitivity (72 of 72 and 65 of 65; 34 of 48 intact ears silent in the edge-width cohort). Clinically, neighboring defects separated by less than the regional reporting threshold (0.20 mm in the middle turn; achieved two-point resolution 0.30 mm) are reported as one unresolved lesion complex with its cumulative duct extent and its count of lost outer hair cells, and apical regions situated behind a strong basal lesion carry a “possibly shadowed” confidence flag for upstream wavefield attenuation.

#### Scars, broadband reads and smooth losses on the sealed bank

A scar, a lesion with stiffened tissue, is read as one stiffened lesion in 28 of 28 middle-turn reads. At the base, narrow lesions are read through their limit-cycle tones (Supplementary Text; Tables S3 and S4), and broad losses 2 to 4 mm wide are read by the broad-loss class, 29 of 34 as broad or diffuse after 64 s.

#### Lesion forms outside the reconstruction basis

A lesion form outside the reconstruction’s basis is reconstructed as the nearest form within it. On the development cohort, before a stiffness term was added, a scar (dead outer hair cells over a partition stiffened 1.3-fold) was reconstructed as two lesions at its edges in 24 of 24 middle-turn reconstructions. With one stiffness term per lesion, the sealed bank reads the scar as one stiffened lesion in 28 of 28 middle-turn reads and in 30 of 30 apical reads with the apex-band chirp after 64 s; read through another anatomy, 11 to 13 of 28 middle-turn scars are read as one and 8 to 15 as two. Scattered gaps (5 percent of sections at two-thirds survival) are read as diffuse in 8 of 16 middle-turn reads at each recording time and as focal in the other 8. Smooth losses 2 to 4 mm wide are read with their true width in at most 6 of 20 middle-turn reads and otherwise as diffuse, as one narrow lesion or as two. A broad-loss class, with one lesion of variable shape (a plateau with edges) and a whole-cochlea template for losses wider than the reading window, extends the basis; it reads 29 of 34 smooth losses as broad or diffuse after 64 s (85 percent) and 12 of 12 in the middle turn with the right extent, leaves the focal reads of the development regression bank unchanged (20 of 20), and after 4 s finds 13 of 34, the remainder unanswered at the 25 dB SPL screening level.

#### First-visit tone erasure, adversarial perturbations and lesion morphology

Without any earlier recording, tone erasure at 70 dB SPL places the middle-turn first-visit lesions it finds to a median 31.7 µm across anatomies and 6.4 µm on the reference anatomy on a sealed bank (10 of 30 found, 7 strays in 45 intact ear-windows). Under 8 of 12 adversarial perturbation arms (compression slope 0.3, knees 6 dB lower, efferent gain drift of 2 to 5 percent, ligament ×1.2, tone level ±3 dB, doubled roughness), the first-visit tone-erasure read keeps 7 to 8 of 10 cross-model lesions at a median 17.5 to 53.4 µm with at most 1 stray in 5 intact ears, and at three times the noise it withholds localization.

On matched anatomy inside a 1.0 mm dead zone (90 percent loss), the exact reader resolves a surviving bridge down to 31 µm at 64 s (22 to 36 µm across zone signal-to-noise ratios of 7 to 140 at 4 s; the registered 80 µm size line was met). Lesion half-widths are estimated to within 1 to 5 µm in the middle turn (7 µm at the apex) and lesion depth to within 0.01 to 0.03 of the fractional loss, and a lesion edge that sounds a limit-cycle tone is tracked between sessions through the frequency of its tone (Supplementary Text; Table S5). Every lesion receives its *x*, *y*, *z* coordinate on the 3D cochlea, with 94 percent of the scala tympani mapped onto three-dimensional specimen anatomy, and the reflection frequency matches the tonotopic place frequency from 8 to 26 mm, acting as a physical ruler along 8 to 26 mm of the duct.

#### Limit-cycle interferometry, passive listening and the dispatcher

Across the partition, CWT routes lesions according to their local micromechanical dynamics. Quiet focal defects are inverted directly by exact-scattering tomography, whereas steep, narrow high-contrast cliffs, predominantly in the basal turn, drive coherent standing-wave limit cycles that engage an autonomous interferometric channel (observed in 10 to 21 of 40 ears per build under the broadband chirp and 6 to 14 under the apex-band chirp, and evaluated separately from the static scattering read). In the basal turn, the pre-emphasized basal session chirp detects 11 of 11 lesions against baseline (14 of 17 placed within 1 mm), non-ringing single basal lesions localize to a median 98 µm under exact scattering (5 of 20; basal pair separation lies outside the exact-scattering channel), and limit-cycle interferometry tracks edge shifts at −0.75 to −0.83 Hz/µm at 9 mm and −0.35 to −0.37 Hz/µm at 15 mm, matching 0.94 to 1.03 (9 mm) and 1.06 to 1.11 (15 mm) times the local analytical Greenwood frequency-place derivative *df*_c_/*ds* (two DELTA ears), while shifting by at most 0.31 µm at 9 mm and 1.56 µm at 15 mm across 0.80 to 1.30 times annular-ligament stiffening with no mode hops.

Spectral inversion of decaying tails further places decaying ringing lesions to a median 34.4 µm (*n* = 9), and on a sealed master bank of 190 cross-model ears answered once, a dispatcher that routes ringing ears to acoustic listening and first visits to tone erasure ahead of exact scattering reads 127 of 190 ears correctly (66.8 percent) against 43 of 190 (22.6 percent) for exact scattering alone, with all 84 discordant ears in its favor (exact McNemar *P* = 1.03 × 10^−25^; 32 of 38 against 10 of 38 on the reference anatomy). Across all 12 builds, passive listening scaled to each ear’s CT cochlear duct length places 129 of 149 ringing lesions (86.6 percent; 92.1 percent of the 140 sustained ringers) within 100 µm at a median 23.9 µm, against a median 818 µm and 10 percent within 100 µm with the reference duct (read post hoc on opened banks).

### Section S4. Cross-Anatomical Generalization and External Datasets

#### Per-ear adaptation across anatomies

The inversion was executed across independent, multimodal-validated donor specimens, each preserving unique inter-individual variations in the bony spiral, otic capsule constraints, and middle-ear geometry validated by optical micro-slicing (*11*) rather than merely scaling a single idealized template, showing that the modality tracks universal physical laws rather than geometry-specific computational artifacts. The adaptation uses only each ear’s own response: it fits a place stretch, a shift and per-curve gains of the reference healthy norms to that ear’s level ladder, with no anatomy input and no access to the truth, and it was locked before the sealed bank was read once. Its residual place offset on the sealed ears spans −0.009 to +0.082 octave per build; a fixed 0.0115-octave apical correction registered beforehand improves apex-band placement from 89 to 52 µm, better on 10 of 11 builds. Twelve generated three-dimensional cochleae spanning 2.25 to 3.0 turns and 29.5 to 40 mm basilar-membrane lengths expand the anatomical test population on demand.

#### Specificity across unseen anatomies

Across five unseen donor specimens, automated per-ear level-ladder and tonotopic-stretch adaptation achieved 80 percent lesion detection (169 of 210) at 0.079-octave precision while reducing false detections by 81 percent relative to the unadapted reference template (from 329 to 61, raising intact ears free of false detections from 6 to 22 of 30); in paired reads across 400 ears, false detections fell from 682 to 132 and clean intact ears rose from 8 to 44 of 60, with 302 of 420 lesions detected (344 by the unadapted reader). In the 2,928-ear sealed trial, CWT reached an AUC of 0.805 to 0.877 on every specimen with zero exclusions. On nine generated cochleae it had never seen, CWT reached a localization receiver operating characteristic (LROC) of 0.908, against 0.858 for DPOAE and 0.815 for TEOAE, with every quantity within 0.6 standard errors of the real specimens. In the clinical-envelope trial, the severity reconstruction returned no false detection in 972 of 972 intact ears.

#### Cross-anatomical benchmark performance

Cross-anatomy benchmark evaluation confirmed that wavefield phase-gradient inversion generalizes across distinct human temporal-bone geometries, with the CWT Reader Engine fixed on DELTA and an automated per-ear calibration of the healthy norms. Inversion performance on the derivation specimen (DELTA, 33.75 mm map length) achieved an overall lesion sensitivity of 82% (69 of 84 lesions found within 2 mm) with a median spatial localization error of 0.40 mm and 100% specificity across intact control ears. Evaluation across the independent held-out cohort (specimens ALPHA, EPSILON, ETA, GAMMA, and ZETA, with duct lengths spanning 29.50 to 32.27 mm) showed that useful lesion-location information survives this anatomical variation. When adapting DELTA’s healthy norms to each ear’s individual level ladder via place stretch and shift, the CWT Reader Engine in session mode found 169 of 210 lesions (80%) on the five new specimens, sharpening the median characteristic-frequency error to 0.079 octave, and raising the intact ears free of false detections from 6 of 30 to 22 of 30. In the 29-bone population trial, placement rebuilt per bone group from the readers’ answers was 82.8 percent within 2 mm (median 0.66 mm; 91.1 percent answered) on the five bones with their own specimen geometry, with far misses on EPSILON and GAMMA, against 93.5 percent (0.48 mm; 90.5 percent answered) on the 24 scaled ducts; replacing each ear’s earlier visit by another ear’s of the same bone left placement unchanged (median 0.51 against 0.52 mm; 91.7 percent of 1,305 ears against 91.2 percent of 580 ears within 2 mm) and detection nearly so (AUC 0.888 against 0.880). The laser-assisted arm found 19 of 20 lesions in ears with a five-fold stiffer eardrum, improving to 0.062 octave, while intact ears free of false detections rose from 6 of 40 to 25 of 40. Furthermore, inferred audiograms on completely intact ears across all five new specimens achieved exactly a 0.0 dB error. Applying the unscaled reference basilar-membrane map to anatomies of different duct length introduces a linear spatial offset proportional to the length mismatch (Δ*L*/*L*), +1.9 mm for the CWT Reader Engine in session mode and +2.2 mm for the laser arm, which is eliminated when place is normalized to characteristic frequency (octaves) or percentage duct length. Localization and the healthy reference transfer differently: the CWT Reader Engine in session mode returned no false detection in 6 of 30 intact held-out ears. Selecting the nearest-shape (A, B, H) specimen as the operator performs no better than DELTA (middle turn, 64 s: 22 of 34 singles found at a median 32 µm against 26 of 32 at 23 µm; read post hoc on CT-selected operators), which places the cross-model error in the specimen’s per-bin 25 Hz fine structure rather than in gross shape. A patient-specific fluid operator therefore needs lumen segmentation finer than 125 µm cone-beam CT: no cone-beam lumen passed the registered gate (threshold segmentation 8.1 times the micro-slicing scalae).

Evaluating spatial accuracy in characteristic frequency eliminated anatomical length bias, matching target lesion frequencies across all five held-out donor geometries within local filter bandwidths. The sealed bank of the exact-scattering reconstruction holds both anatomical builds of every specimen (surface mesh and label-volume voxel segmentation); pooled over the twelve builds, it estimates middle-turn lesion half-widths to within 1 to 5 µm with each build’s own model, which confirms that micromechanical scattering features transfer across disparate 3D surface discretizations. Read through DELTA’s model on the eleven other builds, it places middle-turn single lesions to a median 24 µm after 64 s and 48 µm after 4 s (89 and 179 µm at the 90th percentile), finds 49 to 53 of 64 of them as one lesion, separates pairs 0.50 mm apart (6 of 6 reads at each recording time) and returns no false detection in 88 intact-ear reads; with the apex-band chirp it finds 79 of 84 apical single lesions after 64 s, places them to 61 µm and separates apical pairs 0.50 mm apart (12 of 14). A reader with no model, which detects the change between two visits of one ear by band energy and places it with one or two echo atoms, found 64 of 66 middle-turn single lesions (97 percent) at a median 26 µm after 4 s on the same 11 builds, against 49 of 64 for the cross-model exact-scattering read, but split 0 of 6 pairs 0.50 mm apart at 4 s (4 of 6 at 64 s) against 6 of 6; these banks had been opened for scoring before this reader was run. Incorporating specimen-specific footplate area scaling in the forward middle-ear operator preserved stapes input impedance matching, allowing laser-interferometric eardrum deconvolution to return no false detection in 25 of 40 intact held-out ears behind severe tympanic membrane stiffening. On the five own-geometry OpenEar bones of the 29-bone trial, 734 of the 1,061 reads missing by more than 2 mm lie in the apical turn, 122 at the grid edge, 59 at the footplate and 57 at a second minimum; on EPSILON, GAMMA and ALPHA the per-ear fit settles at too large a stretch (median 1.13 to 1.24 against 0.99 on DELTA), with footplates of 1.75 to 2.39 mm² against DELTA’s 3.26 mm².

#### Held-out anatomies, external datasets and duct length

In the basal window, a one-seating suppressor-tone read on a sealed bank of 160 new model ears across six builds reaches an AUC of 0.897 behind a reflecting probe, against 0.593 for a re-seated two-visit read (difference 0.304, 95 percent interval 0.120 to 0.484) and level with an absorbing-probe two-visit read (0.896).

On H02, the engine’s basilar-membrane midline lay a median 61 to 97 µm from the synchrotron landmarks on grids of 31 to 150 µm, and its partition strip was 41 to 56 percent narrower than the membrane. On 22 of the 23 bones, clinical CT lay a median 0.075 mm from micro-CT on the cochlear surface, basal-turn diameter A agreed to a median 0.071 mm, and the basilar-membrane length derived from it to a median 0.25 mm (0.8 percent; 90th percentile 0.52 mm). Through noise-free ECochG cochlear-microphonic fitting on DELTA and GAMMA, the correct individual anatomy is selected in 25 of 25 ears (fig. S8); from the acoustic wavefield, the duct-length error is 1.55 mm from a single ear and 0.33 mm pooled over the 29 virtual ears of one bone; fused with clinical CT, the acoustic duct length reaches a median error of 0.225 mm on 21 bones (90th percentile 0.698 mm), below CT alone (0.268 mm) and the sound alone (0.332 mm); the CT-derived length sets the Fusion CWT-CT operating envelope at 140 µm (middle turn) and 196 µm (apex) for 92 of 137 singles found, against 9 to 22 µm with the true length, and every lesion receives its *x*, *y*, *z* coordinate on the 3D cochlear anatomy; the mapping of arc length to three-dimensional coordinates is given in the Supplementary Materials. Forward-model delays differ from human norms (2.0 to 2.6 times for roughness reflections, 0.3 to 0.6 times for lesion echoes) and require calibration in the first-in-human feasibility study.

Read by both locked readers on the same 400 ears of the five held-out specimens, adaptation cut false detections by 81 percent, from 682 to 132 (95 percent confidence intervals 74 to 83 percent and 79 to 87 percent in the two sealed sets), raised the intact ears free of false detections from 8 to 44 of 60, and detected 302 of 420 lesions (344 unadapted). On 29 further bones to which no reader was fitted (2,581 ears; five on their own geometry and 24 at their own measured size on the reference duct, including BETA and THETA, which were excluded from the primary trial), the locked session reader detected damage against cellular truth at the AUC given in R1.5, reaching 0.862 on BETA and 0.877 on THETA. With the sensor noise raised on the same bones, CWT keeps an AUC above 0.75 up to 8 times the probe’s sensor noise, where TEOAE falls below 0.75 at 2 times and DPOAE at 4 times. It returned a place for 90.6 percent of single-lesion ears and put 91.7 percent of those within 2 mm of the lesion (median error 0.51 mm; *r* = 0.956 between estimated and true place). Replacing each ear’s earlier visit by another ear’s of the same bone left placement unchanged (median 0.52 mm; 91.2 percent within 2 mm), so the read does not depend on the ear’s own reference recording.

The standard broadband session of every test, CWT and both emissions, interrogates the high- and mid-frequency turns (8.0 to 24.5 mm from the base); deep apical imaging (20 to 28 mm) is governed by the dedicated apex-band protocol (214 to 764 Hz), which separates 0.30 mm apical pairs at 64 s and places single apical lesions to a median 5 µm. In copies of the reference anatomy scaled to be 7 percent and 17 percent longer (×1.07 and ×1.17), characteristic frequency placement reaches 0.069 and 0.063 octave error. Read through DELTA’s model on the 11 other builds without refitting, the exact-scattering reconstruction places middle-turn single lesions to a median 24 µm after 64 s and 48 µm after 4 s, apical lesions with the apex-band chirp to 61 µm, and separates pairs 0.50 mm apart, with no false detection in 88 intact-ear reads.

### Section S5. Detection Performance, Disease Patterns, and Comparison with Otoacoustic Emissions

#### Distinction from otoacoustic emissions

CWT and otoacoustic emissions record sound from the same ear canal, yet they solve different physical problems. A signal is not a modality: radiography had used transmitted X-ray photons since 1895, and computed tomography earned Cormack and Hounsfield the 1979 Nobel Prize because it reconstructed cross-sections from those same photons. Conventional TEOAE and DPOAE measure how much sound the ear returns, summed over the ear-canal cavity into one level per band, and the phase of the backward-traveling wave is discarded. CWT keeps that phase, measures the group delay 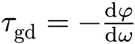 across frequency, separates cochlear reflections from canal standing waves and solves the inverse problem for the place and cellular state that sent each reflection.

Echo timing alone cannot give place. The echo peak time falls from 2.68 ms for a lesion at 3.5 to 4.5 mm to 0.43 ms at 7.5 to 8.5 mm and rises again to 0.75 ms at 11.5 to 12.5 mm, so one arrival time maps to more than one place along the cochlea; the phase-dispersion inversion resolves the ambiguity.

The outputs differ in kind (Table S12). Across 1,080 sealed ears CWT detected focal lesions at AUC 0.925 against 0.549 for TEOAE (sensitivity 87.4 against 14.3 percent; ΔAUC +0.376, 95% CI 0.336 to 0.414). Two 1 mm lesions return stapes echoes of −8.0 and −12.1 dB relative to the intact wave, while click-ABR wave V changes by 3.09 and 1.55 percent.

#### Detection against lesion truth

Scored against the lesions themselves, with the same ears, readers and ratings of the 2,928-ear sealed trial, CWT detects cochlear damage at an AUC of 0.871, against 0.777 for DPOAE and 0.719 for TEOAE. The 20 dB audiometric reference labels 55 percent of these damaged ears as healthy, so detection is scored against the lesions themselves. In pre-audiometric outer-hair-cell damage, the lesioned ears whose audiogram stays under 20 dB (923 of 1,740), CWT flagged 49.5 percent, against 17.4 percent for TEOAE and 34.1 percent for DPOAE, and inside the 2,051 audiogram-normal ears of the 2,928-ear trial it reached an AUC of 0.775 against 0.545 and 0.631. Binary pass or refer is the whole output of an otoacoustic emission screener and the smallest part of CWT’s output: CWT also places lesions to a median 3 to 7 µm, counts working outer hair cells in the middle turn to 5 to 10 percent and predicts the audiogram to 2.6 dB. With 6 dB more probe noise at laboratory seating with the specified absorbing probe and no front end (204 ears, scored against the 20 dB audiogram), CWT reached an AUC of 0.959, outperforming TEOAE (0.822, *P* = 0.001) and DPOAE (0.894, *P* = 0.037), and with one seating per visit and an absorbing probe it reached 0.877 in the added session of the registered 29-bone trial. In hardware ablation arms without an absorbing tip, CWT reads 0.475 raw (reflecting-probe arm of the same experiment, against 0.925 for TEOAE and 0.943 for DPOAE) and 0.505 behind the delay-only clinical front end (registered clinical session of the 29-bone trial, against 0.738 and 0.800), which establishes an absorbing or damped insert tip as the physical prerequisite for phase-coherent clinical tomography. For detection with localization, CWT led in the pilot trial (LROC 0.786 against 0.725 and 0.766) and on nine generated cochleae (0.908 against 0.815 and 0.858).

#### Localization, noise and probe-tip benchmarks against otoacoustic emissions

CWT is a spatial imaging modality, and its comparison with OAEs begins with localization: it achieves a localization receiver operating characteristic of 0.908 across unseen generated cochleae (TEOAE 0.815, DPOAE 0.858), and in the 300-ear multi-reader multi-case sizing pilot with 30 readers per test an LROC of 0.786, ahead of distortion-product (0.766) and transient-evoked otoacoustic emissions (0.725). Coherent wavefield back-projection extracts phase-locked spatial information that scalar energy detectors lose: in a 204-ear mini-trial at laboratory seating with an absorbing probe and no front end, scored against the 20 dB audiogram, under +6 dB probe noise CWT reaches an AUC of 0.959 while TEOAE falls to 0.822 and DPOAE to 0.894, outperforming TEOAE (*P* = 0.001) and DPOAE (*P* = 0.037); with the specimen as the unit of clustering, the TEOAE difference holds (*P* = 0.003) and the DPOAE difference does not (*P* = 0.14). With one probe seating per visit, CWT reaches an AUC of 0.877 in the added session of the registered 29-bone trial, within 0.011 of the laboratory read (0.888), and 0.795 behind the front end on the 48-ear hardware gate (against 0.396 to 0.735 across reflecting-tip arms, calibrated or not), and read-side canal-area correction raises a gate arm with the canal area redrawn at each seating from 0.537 to 0.787 (Supplementary Text).

#### Disease patterns, smallest detectable lesions and audiogram-normal ears

At 95 percent specificity on a sealed bank of 29 bones (58 ears per cell, outer-hair-cell patterns typical of each named condition), CWT detects noise notches and acoustic trauma in every ear (1.00), mid-frequency loss in 0.99 (marked) and 0.87 (mild), narrow and wide focal dead regions in 0.96 and 0.90, marked and earliest ototoxic fronts in 1.00 and 0.58, equal-loss metabolic patterns in 0.95 (marked) and 0.58 (mild), and broad low-frequency loss in 0.25 to 0.28. CWT detects 57.1 percent of the smallest lesions in the bank (154 to 200 lost outer hair cells), whereas half the readers detect an ear by TEOAE only once it has lost 926 cells and by DPOAE once it has lost 618. Inside the 2,051 audiogram-normal ears of the 2,928-ear trial CWT reached an AUC of 0.775 against 0.545 and 0.631 (Table S7).

### Section S6. Cellular Cytometry, Differential Phenotyping, and Objective Audiometry

#### Detection, counting and audiogram from the level ladder

Level-ladder chirps detect outer-hair-cell lesions from 11.1 to 26.8 mm without a healthy reference template, and a pre-emphasized high-frequency chirp detects 11 of 11 basal lesions at 55 dB. An aimed real-time micro-burst completes the examination in 3 to 4 s per ear, detecting 20 of 21 lesions with 0 false positives. Working outer hair cells are counted blind in the middle turn to within 5 to 10 percent error (best reader for each lesion kind), the locked census reader identifies 24 of 24 intact ears as intact on the first visit, and inter-visit cellular changes are tracked to within 8 to 10 percent. Electrocochleography combined with CWT counts inner hair cells to within 4 percent error (2.5 to 4.2 cells) in noise-free round-window recordings on the matched anatomy. Cellular counts remain invariant to a plus or minus 15 percent change in assumed longitudinal cell density, which shifts total ear counts by 0.9 percent or less. A single ear-canal recording predicts the behavioral audiogram to a median error of 2.6 dB across all frequencies.

#### Outer-hair-cell census across regions, lesion forms and visits

CWT leverages the power-law saturation of outer-hair-cell prestin electromechanics (*30*), whose compressive growth falls from 0.99 to 0.33 dB per dB above 20 dB SPL, to generate the first non-invasive, physical count of surviving sensory motors in situ. Grounding the cellular cytometry integral in an assumed density of 400 outer hair cells per mm, reflecting human apical four-row regions alongside three primary rows (*31, 32*), CWT was evaluated across a sealed blind set of 24 region-specific ears (12 middle, 12 apical) across seven visits encompassing narrow, broad, multi-focal, and sloping degenerations. The CWT Reader Engine counted absolute outer-hair-cell loss to within 25 cells (14% error) for narrow focal lesions in the middle turn and 13 cells (9% error) at the apex, while resolving paired lesions to within 164 cells (25%) and 123 cells (22%), leaving all intact visits clean (24 of 24 intact visits in each region).

CWT reads outer-hair-cell survival depth to a median 7 percentage points and counts outer hair cells blind to within 5 to 10 percent in the middle turn on the sealed motor census (best reader for each lesion kind: mild zones, slopes and narrow lesions) and, on the sealed scorecard of the reference anatomy (DELTA; Benchmark 3), to within 9 to 14 percent for narrow focal lesions and 22 to 25 percent for paired lesions, and to within 11 to 44 percent in the middle turn and 9 to 75 percent at the apex across all lesion types; lesion detection and spatial localization generalize directly across unseen anatomies on a first visit without prior data (R1.1, R1.6), whereas absolute cellular cytometry operates under patient-matched normalization, through an individual anatomical model or an intra-individual baseline: a first-visit census on an unmatched anatomy reads intact ears as short of cells, and against each ear’s own baseline serial outer-hair-cell counting transfers across all six specimens to within 20 to 39 percent.

#### Serial cell counts against the ear’s own baseline

Counting against the ear’s own earlier recording, follow-up counts fall within 57 to 82 cells (20% to 23%) in the middle turn and 68 to 167 cells (22% to 39%) at the apex on all six anatomies, remain within 59 to 80 and 75 to 162 cells after the CWT probe is re-seated, and estimate the change between visits to within 42 to 131 cells, while intact follow-ups remain free of false detections (6 of 6 in the middle turn on every specimen, 5 to 6 of 6 at the apex).

#### Inner-hair-cell counting by electrocochleography

Across 25 ears on each of two anatomies, with 17 inner-hair-cell lesions scored, the median lesion count error is 2.5 and 4.2 cells (4% on each) with a near-field round-window electrode in the absence of recording noise; single-presentation noise of 5 percent gives a 100 percent error. Under patient-matched anatomy, inner hair cells are counted to within 4 percent (2.5 to 4.2 cells) by near-field round-window ECochG without recording noise, and single-presentation noise of 5 percent gives a 100 percent error (89.9 cells); with 5 µV single-sweep noise (referred to a stand-in 10 µV action potential, as the modeled electrocochleography is calibrated in potential ratios), 4,000-sweep averaging achieves a median error of 3.9 cells per lesion at the round window and 5.5 cells at an ear-canal electrode, which reaches the round window’s 250-sweep median error of 8.2 cells. Multi-sweep averaging and matched anatomical or baseline normalization are therefore the operating specification for quantitative inner-hair-cell cytometry (unmatched cross-anatomy electrode projections yield offsets of 28 to 102 cells); read on the DELTA model ear (sealed, 50 patients of five anatomies), ECochG alone reaches at best a 43.7 percent median inner-hair-cell count error (97.9 to 100 percent noise-free), placing quantitative IHC counting on the patient’s own anatomy.

#### Inner-hair-cell counts and the electrode transfer function

The fused read also removes the diagnostic degeneracy between OHCs, IHCs, and ribbon synapses. In the engine’s verification tests with the true electrode (7 mm, gain 3.7), an inner-hair-cell survival of 0.3 is read back as 0.302 (279.0 cells lost against a true 280), an intact ear with roughness read on a smooth model ear reads 0.0 cells lost, an OHC lesion leaves the IHC reading at full survival everywhere, and a synaptic loss leaves the IHC reading unchanged while halving the action potential exactly. Under matched anatomy with the electrode fitted on DELTA’s patients, inner-hair-cell cytometry achieves a median count error of 4 percent (2.5 to 4.2 cells) in noise-free round-window recordings; because 5 percent single-presentation noise gives 100 percent (89.9 cells), and ears without inner-hair-cell loss in the patient bank read a median false loss of 51.8 cells without noise, multi-sweep averaging is the specified operating regime. In the same fitted-electrode census, intact ears read a median 113 cells lost without noise and 117 at 5 µV and 4,000 sweeps, so IHC-only ears are classed right in 42 and 8 percent (Table S24). With 4,000-sweep averaging at 5 µV single-sweep noise (referred to a stand-in 10 µV action potential), the non-invasive ear-canal electrode reaches a median error of 5.5 cells per lesion on the matched anatomy, matching the round window’s 250-sweep median error of 8.2 cells (3.9 cells at the round window at 4,000 sweeps), and classes 75 percent of IHC-only and 73 percent of synapse-only ears at a single visit. Quantitative IHC cytometry therefore specifies either patient-matched anatomy (such as Fusion CWT-CT) or longitudinal baseline normalization; unmatched cross-anatomical electrode projections yield offsets of 28 to 102 cells. With the OHC map supplied, 106.4 inner hair cells lost are counted as 106.9 when OHC and IHC damage coincide and as 106.0 when they lie at different places. CWT establishes that macroscopic far-field potentials (cochlear microphonic, summating potential, action potential) are mathematically ill-posed without an independent mechanical prior. With the OHC map in hand, the electrode’s space constant is solved exactly (7 mm) and its gain to within 0.4%. A fitted zone solver reads intact ears at a median 0 cells lost (development ears on DELTA), against 51.8 cells for the census on the patient bank, and replacing a single round-window lead with a basal-canceling bipolar electrode montage on DELTA extends apical synaptic reach to 20 and 23 mm (signal share 0.528 and 0.430, a full 2 mm zone within 5.4 and 39.5 s, against 0.061 and 0.015 at the round window alone), with the montage weight fitted per patient. The two-pulse phase-cycled echo tells intact ears, ears with an added longitudinal basilar-membrane coupling perturbation (a non-cell-loss mechanical comparator) and all cells alive, and ears with sensory-cell loss apart in 93.3 percent of 30 sealed ears (10 per class on DELTA and GAMMA), calling 0 of 10 coupling ears cell loss.

#### Strial, synaptic and operating-point discrimination

Against the ear’s own baseline, electrocochleography and the CWT ladder recover the strial factor to a median 0.004 (90th percentile 0.009) on two held-out anatomies (5 µV per sweep, 2,000 sweeps); a strial drop and an operating-point shift (static bundle bias and knee) are never misclassified as each other; because single-visit discrimination is 58 percent balanced accuracy (operating-point shifts otherwise reading as intact or combined), longitudinal confirmation across two visits against the ear’s baseline serves as the diagnostic criterion for strial decline. The four-way phenotype separation is specified for patient-matched anatomy or the ear’s own baseline; single-visit electrocochleographic discrimination across unmatched anatomies under identical audiograms takes anatomical normalization. Across 400 strial and 400 outer-hair-cell-loss evaluations on held-out GAMMA and ZETA anatomies (discriminant fixed on DELTA, post hoc), round-window electrocochleography separates metabolic strial decline from outer-hair-cell loss in 377 of 400 (94.3 percent) and 368 of 400 (92.0 percent) cases (374 and 372 of 400 with combined round-window and ear-canal electrodes; 264 and 265 of 400 at a single visit with the ear-canal electrode alone). With probe re-seating phase drift removed (re-seating up to 1.5 mm and sensor noise included), the probe-alone acoustic rule fixed on DELTA identifies the stapedial pre-load of endolymphatic hydrops in 600 of 600 development evaluations across the five other anatomies and separates severe from mild hydrops by the late cochlear echo in 2,400 of 2,400 paired comparisons across all six specimens. In the model, hydrops loads the stapes as a 1.15-fold ligament stiffening, and this pre-load alone reads as hydrops.

Synapse-loss zones are mapped place by place with a round-window tone-burst sweep: at 5 µV per sweep and 1,000 sweeps per place, a per-place reader fixed before the sealed draw finds 90 percent of 2 mm zones in the base and 67 percent in the middle turn (52 percent of all zones with no false zone, median place error 0.24 mm, against 7 percent for clicks) on 10 ears of five held-out anatomies, and the ear canal reaches 52 percent at 2 µV and 16,000 sweeps; the sweep’s reach is the base and middle turn.

#### Objective audiogram across anatomies

The modality computes model auditory-nerve thresholds (20 spikes per second) directly from 3D cytometric damage profiles of 16 held-back middle-turn lesions on the reference anatomy with a median error of 2.6 dB end to end, 1.8 dB across all 16 from the true cellular map and 1.7 dB on the coarse subset. The thresholds come from the model auditory nerve, every ear is predicted within 15 dB, and in 15 of 16 ears the true audiogram falls inside the predicted band at every frequency; on held-out anatomies in development the error is 5 to 6 dB.

### Section S7. Middle-Ear Deconvolution and Conductive Pathology

#### Wideband tympanometry sweep

A probe-only wideband tympanometry sweep of seven static-pressure steps finds the middle-ear peak pressure exactly (−150, −50 and +50 daPa) and the canal volume within 0.05 mL on 52 to 53 of 60 tympanograms per specimen, and all 50 second-pass recordings pass their controls.

#### In-canal acoustic inversion against laser Doppler vibrometry

In-canal acoustic inversion was validated against laser Doppler vibrometry of the umbo: the CWT probe-only wideband tympanometry tables sit within 0.081 dB of the laser’s and match its lesion detection behind a stiffened eardrum within the registered margin of 10 percentage points, without optical access to the eardrum, and with the optical operator 19 of 20 lesions were localized across five held-out donor temporal bones.

#### Optical validation against laser Doppler vibrometry

Laser Doppler vibrometry of the umbo served as the independent optical validation comparator for the acoustic transfer matrix. In an initial pass, the optical comparator extracted the added eardrum stiffness to within 5% of its true value (+951 to +1035 N/m) with 0 of 6 false positives, reducing false-positive detections from 22 to 5. Behind the same stiffened eardrum the laser detects 16 of 24 lesions and returns no false detection in 17 of 24 intact ears, against 1 of 24 for probe inversion alone. The wideband tympanometry tables sit within 0.081 dB of the laser’s; on the sealed bench the laser finds 20 of 24 lesions behind the stiff eardrum, returns no false detection in 34 of 48 intact ears and locates the eardrum to 0.038 mm, so the CWT probe-only sweep matches it within the registered margin of 10 percentage points. LDV observes umbo velocity directly, but it requires a laboratory console and optical access to the eardrum.

Closed-loop drive equalization eliminated acoustic reverberation artifacts, reducing false detections from 22 to 0 and identifying 4 of 4 lesions on development ears. On benchmark evaluations sealed behind the Anti-Inverse Crime Firewall with the optical operator, the protocol maintained 100% specificity (8 of 8 intact ears) on the reference anatomy and localized 19 of 20 lesions (95%, median error 0.062 octave) across five held-out donor temporal bones.

#### Middle-ear stiffening, otosclerosis and conductive attenuation

To evaluate the system under severe conductive impairment, we modeled a +1,000 N/m tympanic stiffening (a fivefold increase to 1,250 N/m), matching the 1,000 to 2,500 N/m quasi-static stiffness range measured in experimentally stiffened human temporal bones that produces a 10 to 25 dB transmission loss at 1 kHz (*65*). At ambient pressure the CWT probe alone leaves the middle-ear transfer matrix underdetermined, which produces false positives behind stiff eardrums and misclassifies conductive losses as mixed (Table S6); the static-pressure sweep supplies the missing information. Acoustic probe inversion alone recovers 85.3 percent of the eardrum stiffness change and detects 19 of 24 cochlear lesions behind the stiffened eardrum. Read with the wideband tympanometry tables, the sealed bench finds 19 of 24 lesions behind the stiff eardrum and leaves 31 of 48 intact ears silent, and the sweep locates the eardrum to 0.033 mm. Wideband tympanometry (WBT) needs no optical access to the eardrum and no instrument beyond the CWT probe, and it reads middle-ear pressure and canal volume within the same recording.

Because the active cochlear amplifier operates via nonlinear prestin feedback across its compression ladder (35 to 65 dB SPL, above the 25 dB SPL linear imaging level), severe conductive attenuation reduces both the incident wave and the returning echo, dropping the echo below the microphone noise floor; adaptive two-pass equalization restores the intracochlear drive within stimulus limits, equalizing the drive of the second pass with the patient-specific insertion loss measured in the first (Methods).

Across 36 specimen pairs, none of the 36 conductive pathologies tested produces a recording that resembles a sensory lesion (noise-normalized distance *d* ≥ 5,186, against about 95 for an acoustic twin), and all 14 physical middle-ear and cochlear parameters are identifiable to within 1.07 percent across all channels and 4.3 percent from the probe alone. A joint eardrum and stapes-ligament read measures otosclerosis stiffness factors of 2.008, 5.077, and 10.80 against true values of 2, 5, and 10, reducing the root-mean-square (rms) cochlear impedance error behind a stiff ligament from 93 percent to 0.3 percent in 14 development ears with umbo LDV. On 1,072 sealed compound ears, the joint readout assigned the correct diagnostic class in 882 (82.3 percent, probe-alone route) and flagged an altered middle ear as conductive in 968 of 1,000 cases with zero false flags across 72 normal ears, cleanly separating stapedial fixation from eardrum stiffening for pre-surgical planning, and from the probe’s impedance alone ossicular-joint damping is never classed as an annular-ligament or eardrum change on two held-out anatomies (five-class accuracy 58 percent, joint damping and joint stiffness sharing one class); in development, the compound read recovered middle-ear transfer to a median error of 0.36 dB and within 10 percent in 12 of 15 disease states.

Behind normal, stiffened-eardrum and stiffened-ligament middle ears, and within conductive attenuation below 20 dB, two-pass wideband tympanometric equalization keeps cochlear tomography in operation (39 to 43 of 48 lesions detected with the compound front end behind normal and stiffened middle ears; 22 of 48 at 10 dB fixation and 30 of 48 at 10 dB effusion). At conductive attenuation of 20 dB or greater, detection follows the attenuation depth (10 of 48 and 4 of 40 lesions at 20 and 30 dB fixation, and 15 and 5 of 48 at 20 and 30 dB effusion) and falls faster behind fixation than the round-trip echo deficit alone (likelihood ratio 19.0 on 2 degrees of freedom for the laser-deconvolved read, *P* < 0.0001), so no single deficit curve fits every arm (a common curve would place half-detection at 11.6 dB of echo deficit with laser deconvolution and 7.1 dB from the probe alone); this specifies middle-ear treatment or effusion clearance prior to cochlear mapping (Supplementary Text).

Re-read post hoc with the tympanic reference plane fitted jointly from the acoustic inversion misfit, the 1,072 sealed compound ears give, from the probe alone, 969 of 1,000 altered middle ears flagged as conductive (all 31 misses at the mildest, twofold ligament stiffening) and 0 of 72 normal ears, the exact conductive mechanism (effusion, stapedial fixation or tympanic stiffening) in 962 of 1,000 (96.2 percent), effusion in 431 of 432 ears with 0 of 640 false calls, the effusion attenuation grade (10, 20 and 30 dB) in 431 of 432, and the fixation grade within one step in 229 of 232 ears on the five other specimens (166 of 232 exact). With the cochlear read deferred behind a flagged middle ear (805 of 894 lesioned ears), 164 of 166 intact cochleae (98.8 percent) behind middle-ear pathology receive no lesion report. On a sealed bank of 130 ears on the five held-out specimens (ALPHA, EPSILON, ETA, GAMMA and ZETA), in which retrotympanic fluid mass (×5 to ×45) and viscoelastic damping (×2 to ×45) vary independently, the probe-alone reader frozen on DELTA’s development bank recovers fluid mass within 25 percent of truth in 90 of 90 effusion ears (Spearman ρ = 0.943) and damping within 25 percent in 82 of 90 (60 of 60 at tenfold damping or more; ρ = 0.943; cross-parameter ρ = −0.143 and −0.042), separates low- from high-damping effusions in 30 of 30 and 30 of 30 ears, and calls effusion in 0 of 40 ears without it. Against the ear’s own baseline recording, the early response (0 to 3 ms), which changes by 0.57 to 0.61 of its norm with a third mobile window and by at most 0.21 with threefold stapedial fixation, combined with a 9 to 17 dB fall of the mid-band cochlear reflection detects third-window defects of 0.5 and 2.0 mm²: with the rule fixed on DELTA (40 of 40 window ears in development), held-out ZETA read once in 4 s acquisitions gives 20 of 20 window ears up to 1.83 times the probe noise floor (19 of 20 at three times), 0 of 140 otosclerotic, sensorineural and intact ears called window at every noise level, and the order of the two window areas in 10 of 10. The registered level-only rules and a single-visit rule did not separate windows (the single-visit rule called window in 96 of 140 non-window ears on ZETA).

#### Lesion detection by middle-ear condition

On the 1,072 sealed compound ears, the joint reconstruction detects 39 to 43 of 48 lesions with the compound front end (39 to 45 with the plain read) behind normal, stiffened-eardrum and stiffened-ligament middle ears; behind fixation and effusion, detection falls (compound against plain read, of 48: fixation of 10 dB 22 against 38, 20 dB 10 against 18, 30 dB 4 against 8 of 40; effusion of 10 dB 30 against 26, 20 dB 15 against 19, 30 dB 5 against 16), and flags effusion and fixation as conductive in 968 of 1,000 ears.

#### False detections behind altered middle ears

The sealed conductive bench places 168 lesions and 192 intact cochleae behind altered middle ears (stiffened eardrum, effusion and fixation). A false detection is an extra lesion location returned along the basilar membrane, and one ear can return several. The middle-ear operator measures the eardrum, and the CWT probe-only wideband tympanometry tables agree with the laser’s within 0.081 dB and are non-inferior to the laser on the sealed bench. With the laser tables, behind a stiffened eardrum the reconstruction raised the intact ears free of false detections from 0 to 16 of 24 and found 20 of 24 lesions, and across the whole bench it doubled the intact ears free of false detections from 18 to 34 of 192 and sharpened place from 0.160 to 0.108 octave. Effusion and fixation lie behind the eardrum, and the compound middle-ear readout identifies them, flagging an altered middle ear as conductive in 968 of 1,000 ears and a normal one in 0 of 72. On intact middle ears the reconstruction remains free of false detections: none in the adaptive loop (20 of 21 lesions found) and in the own-baseline session (26 of 30), 0 of 54 false detections in the acoustic microscope, 24 of 24 intact first visits classified as intact in the motor census, and no false detection in 972 of 972 intact ears in the clinical-envelope severity reconstruction.

### Section S8. Probe Hardware Specifications, Calibration, and Clinical Robustness

#### Sensor information budget

In an information-budget ablation, the particle-velocity channel (*U*) adds less than 1 percent to two-point resolution and laser Doppler vibrometry of the umbo less than 0.5 percent, so ear-canal sound pressure (*P*) carries the spatial information of the reconstruction. *U* and the laser keep their own roles: middle-ear deconvolution, separation of forward and backward waves in the canal, and rejection of swallowing and seal-leak artifacts. Sub-100 µm imaging of the middle turn therefore needs only a standard acoustic probe, with no optical line of sight.

#### Probe reflection and calibration

With reflecting-probe calibration, standard practice in wideband acoustic immittance and forward-pressure measurement, the incident drive matches the ideal probe within ±0.03 dB and estimated lesion centers move 0.00 mm. With per-recording reflectance calibration of the drive, reflecting probes (*r* = 0.5 to 0.9) shift the median lesion place by 0.00 to 0.04 mm. CWT inverts the wave back to its source along the basilar membrane, so an unmodeled reflection at the CWT probe returns as additional echoes, which probe calibration removes. With forward-pressure calibration, cerumen, a soft canal wall or a real canal shape changed detection by at most one lesion against the model canal (134 to 136 of 139, against 135), and place moved at most 0.009 octave.

#### Probe-tip and front-end ablation

In the registered clinical session of the 29-bone trial (R1.6), read behind the clinical front end (a 40 dB calibration chirp at every seating, probe reflection estimated once per ear as the median), with every recording seated anew, probe reflection drawn from 0 to 0.5 at each seating and forward pressure used only to set the DPOAE-gram levels and not applied to the CWT drive, CWT read 0.505 against 0.738 and 0.800. In the gate experiment that preceded it, one seating per visit with probe reflection held at one value per ear between 0 and 0.5 gave 0.577 behind the front end (0.615 bare). In the added session of the registered trial, one seating per visit with an absorbing probe gave 0.877, within 0.011 of the laboratory read (0.888). In the reflecting-probe hardware ablation arms, session detection reads 0.505 to 0.577 behind the delay-only canonical front end without drive calibration (0.475 read raw) and 0.396 to 0.735 with per-seating drive calibration, with the difference residing in the delay-only path, while the emissions, each read from one recording, changed by less than 0.03. Read-side canal-area correction solves canal area alone: it raises a gate arm with the area redrawn at each seating and an absorbing probe from 0.537 to 0.787, and the registered clinical session only from 0.505 to 0.538. The session reader is therefore specified with an absorbing or damped probe tip: on the same 48-ear gate an absorbing probe reads 0.795 behind the front end, above every reflecting arm, calibrated or not (0.877 at one seating per visit in the added session of the registered trial, 0.888 in the laboratory).

#### Probe hardware ablation

The seven probe specifications of the Discussion rest on these ablation reads. *Tip:* absorbing or damped, with a calibration chirp at every seating. On the same 48-ear gate an absorbing probe reads 0.795 behind the front end, and one seating per visit with an absorbing probe reads 0.877 in the added session of the registered trial and 0.888 in the laboratory; a reflecting probe reads 0.475 raw and 0.505 to 0.577 behind the front end. Per-seating calibration of the CWT drive (48 ears per arm, five frozen readers, cellular truth) raises the read with one seating per visit and probe reflection 0 to 0.5 per ear to 0.735 bare and 0.699 behind the front end, against 0.615 and 0.577 without it, and gives 0.624 and 0.617 with reflection 0.5 to 0.9; under the registered clinical envelope, with every recording seated anew, it gives 0.539 bare and 0.396 behind the front end, whose delay-only path (frame stacking and canonical projection) rates lesioned ears below intact ones. Read-side canal-area correction from each seating’s own pressure and velocity solves canal area: it raises a gate arm with the area redrawn at each seating and an absorbing probe from 0.537 to 0.787, and the registered clinical session from 0.505 to 0.538. *Converters:* 16 bits or more. With faults injected raw (bare read, nominal sent wave) against 0.880 without faults, 16-bit conversion reads 0.882, 14 bits 0.629 and 12 bits 0.447. *Clock:* one oscillator for drive and recording, which holds the read at 0.8799 to 0.8801 under a ±50 ppm crystal error with the sent-wave reference taken as nominal. With separate clocks, drift estimated from the session’s 65 dB recording costs 0.0006 under probe noise (drift left a median 0.00037 ppm, 95th percentile 0.0011 ppm, across 1,050 ears), against 0.524 for an uncorrected 1 ppm drift, and whole-recording lag estimation leaves 0.002 to 0.006 ppm of drift at 55 to 65 dB SPL (0.076 ppm at 35 dB SPL). *Crosstalk:* −70 dB or better, which costs 0.0015 with calibration on, against 0.868 at −60 dB and 0.637 at −40 dB injected raw. *Microphone:* flat, with an in situ tube calibration applied to the recorded pressure. For a 1 dB ripple, a 0.02 dB calibration residual reads 0.857 and a 0.1 dB residual 0.765, against 0.554 for an uncorrected 0.5 dB ripple; a forward wave rebuilt from pressure and velocity reads 0.527. *Seal:* an insert tip of 25 dB or more with a verified seal. A noise-only first-order budget then places the middle-turn two-point bound at 57 µm after 64 s in a 45 dB(A) room with body noise (signal-to-noise ratio 688) and at 86 µm at 55 dB(A) behind a 15 dB tip. Under clinical ambient room noise of 45 dB(A) behind a sealed insert tip, middle-turn exact-scattering imaging on six builds read cross-model operates unchanged with 0 false detections across 480 reads and centers single lesions to a median 36 µm (90th percentile 96 µm) after 64 s (degrading at 55 dB(A) behind a 25 dB tip); apical imaging at 25 dB SPL specifies quiet-room conditions or a flat 25 dB insert tip (16 of 19 singles resolved at baseline, 11 of 19 at 45 dB(A) under a flat 25 dB seal). *Sequence:* CWT and wideband tympanometry on the intact, closed ear before any electrode is placed. Of the holes tested (0.10, 0.21 and 0.36 mm), micro-punctures of 0.10 to 0.21 mm preserve same-model exact-scattering imaging (including behind ×2 ligament stiffening), and a sealed instrument on the anteroinferior quadrant preserves same-model localization (8.7 µm median single-lesion error, 60 of 60 0.30 mm pairs split, 0 of 48 false detections); a 0.36 mm perforation or a 0.5 mg floating load that arrives between visits lies outside the sealed acoustic operating window, specifying CWT and wideband tympanometry prior to open myringotomy or umbo instrumentation.

#### Recordings through the clinical front end

With the clinical front end, lesion detection reaches 80.0 percent under patient motion, 78.8 percent after insertion variation and 80.8 percent with a reflecting probe (session reader behind the front end, arm with motion and a probe reflecting 0.5, in which no intact ear stayed silent), against 77.5 percent under stationary conditions, with no false detection in 972 of 972 intact ears, and its census classified 36 of 36 intact ears as intact under motion.

#### Robustness to physiological and environmental variables

The system preserves 80% diagnostic sensitivity and sub-millimeter precision through dynamic patient motion, head movement, respiration, speech, swallowing, and ear-canal thermal shifts. The effect of physiological drift on the read is summarized in Table S8. Forward-pressure calibration and clinical front-end processing preserve lesion detection under ear-canal occlusion, patient motion, and physiological drift: forward-pressure calibration holds stimulus delivery error to 0.69 to 3.87 dB at probe depths of 5 to 15 mm (at most 1.23 dB at 0.25 to 4 kHz) across diverse ear-canal geometries. On 187 sealed ears behind ear-canal variants including 75 percent cerumen occlusion, soft canal walls, and a 17 mm probe insertion depth, CWT detects 127 to 136 of 139 outer-hair-cell lesions and places characteristic frequency within 0.009 octave. A bank of 10,000 three-dimensional cerumen geometries has been modeled; in 87.3 percent of them the 3D canal differs from the one-dimensional canal by more than 0.2 dB below its first cross-mode, so plugged sessions are corrected in 3D. Probe reflection calibration matches an ideal non-reflecting probe to within ±0.03 dB with 0.00 mm shift in lesion placement. Under patient motion and speech, lesion detection reaches 80.0 percent with front-end signal restoration, matching static seating performance (77.5 percent). Cardiac and respiratory pressure fluctuations neither produce false positives nor mask lesions: on 60 sealed ears with 36 lesions, 35 of 36 lesions were found under heart cycles and 34 to 35 of 36 under breathing, against 35 of 36 held still, with characteristic frequency moving at most 0.013 octave. Across posture changes between visits, CWT finds 36 of 36 lesions at ×1.5, 34 at ×2, 31 at ×4 and 29 at ×8. A normal medial olivocochlear efferent reflex alters detection in at most 2 of 24 lesions, and an interleaved level ladder restores detection under a hyperactive reflex from 18 of 24 to 22 of 24 lesions with characteristic frequency placement within 0.01 octave in development. On the sealed bench (48 lesions and 12 intact ears per arm), the read recovers 45 of 48 lesions with 8 of 12 intact ears silent with the reflex off. Under a hyperactive efferent reflex, the interleaved ladder recovers 42 of 48 lesions while intact-ear silence falls from 8 of 12 to 5 of 12 (33 stray answers against 26), the repeated chirp recovers 39 of 48 with 2 of 12 intact ears silent, and normal-reflex arms recover 38 to 44 of 48. Structural stiffness remodeling of 0.8 to 1.5 times beneath a lesion leaves detection (122 to 126 of 183 ears) and tonotopic placement (within 0.03 octave) intact. Across *n* = 1,000 virtual patient ears evaluated under blind probe re-insertion from 7.5 to 30.0 mm insertion depth, combined with 1.0% gain and middle-ear drift, directional wavefield phase extraction matched 84.3% of ears to their own baseline profile (843 of 1,000 ears; 95% CI, 81.9 to 86.4%). Re-seating the CWT probe within a 1.5 mm positioning window induced a median delay shift of only 112 ns (395 ns at most). Directional wavefield phase tracking thereby isolates internal cochlear reflections from probe placement variations. The CWT Reader Engine ran with the particle-velocity sensor’s thermal noise, a randomized 0.3 dB gain and 1° phase calibration error on every recording, and the front end discards frames that fail its time-of-flight and pressure-velocity correlation checks, which removes 98.0 percent of swallowing artifacts and 99.3 percent of seal leaks.

#### Physiological and environmental perturbations

CWT measurements were tested under probe insertion and re-insertion variation, movement, breathing, speech vibrations, middle-ear state, cerumen, cardiac pulsatility and medial olivocochlear efferent kinetics. On 187 sealed ears behind 75 percent cerumen occlusion, soft canal walls and a 17 mm probe insertion, CWT detected 134 to 136 of 139 outer-hair-cell lesions at normal probe depth and 127 to 129 at 17 mm probe distance and placed characteristic frequency within 0.009 octave. Under cardiac pulsation it found 35 of 36 lesions and under breathing 34 to 35 of 36, against 35 of 36 held still; under patient motion and speech, detection with front-end restoration reached 80.0 percent, matching static seating (77.5 percent), and the front end removes 98.0 percent of swallowing artifacts and 99.3 percent of seal leaks. On sealed cross-model ears with a reflecting probe (*r* = 0.5) in 45 dB(A) room noise, two-visit wavefield referencing reaches an AUC of 0.922 (19 of 20 ears read right against 12 of 20 for single-visit tone erasure, *P* = 0.016), while inward-traveling 2f_1_ − f_2_ distortion separated through ear-canal pressure and velocity (PU) maintains a 9.5 dB pooled lesion margin (10.8 to 11.8 dB per build, against 2.8 dB on pressure alone).

#### Extreme posture changes

Cardiac and respiratory fluctuations neither induce false-positive detections nor obscure genuine pathology: 35 of 36 and 34 to 35 of 36 lesions were found, against 35 of 36 held still, place moved at most 0.013 octave, and the cycles left more intact ears free of false detections (up to 11 of 12, against 4 held still). Posture changes between visits of ×1.5 and ×2 kept 36 and 34 of 36 lesions. The ×4 and ×8 arms are deliberate extremes of the posture term. A posture change that large is classified as an altered middle-ear state, which the joint eardrum-and-ligament readout measures at each visit: it estimates ligament stiffness of 2.008, 5.077 and 10.80 against true values of 2, 5 and 10, and lowers the rms cochlear impedance error behind a stiff ligament from 93 percent to 0.3 percent.

### Section S9. Clinical Deployment and Translational Applications

#### S9.1 Clinical Deployment

##### Clinical deployment

###### A spatial address for inner-ear pharmacology

Inner-ear therapeutics have outrun their delivery route. Gene therapy for otoferlin-related deafness restores hearing in children and reaches the cochlea through a surgical round-window injection (*54*); corticosteroids, neurotrophins and antisense agents given intratympanically enter at the same place, and their concentration falls steeply from base to apex along the duct (*158*). The drug arrives where the anatomy admits it rather than where the disease is, and the apical half of the cochlea is the hardest to reach. CWT supplies the spatial readout this route lacks: it maps where surviving sensory cells and lesions lie along the duct before and after treatment (Table S25). Focused acoustic motion does not supply the route itself. At 30 to 70 dB SPL the boundary streaming of the focused field, about a nanometer per second at the target, leaves round-window transport diffusion-limited, raised drug uptake at the target by at most 1.10 times after 1 h against a registered twofold criterion, and produced shear of at most 0.033 Pa, about 360 times below the threshold of membrane sonoporation, so audio-band sound at these levels neither propels nor activates a drug (R3; Table S10). The scan also lets a trial enroll the ear whose surviving sensory bed the scan has already confirmed, as imaging-selected therapy does in other organs (*159*).

###### Cross-sectional and longitudinal clinical deployment

A central translational advantage of Cochlear Wavefield Tomography is its compatibility with both first-visit cross-sectional assessment and repeated longitudinal monitoring. Crucially, CWT does not require a pre-existing patient-specific anatomical model or a prior healthy recording. For a previously unseen patient, the proposed clinical workflow combines rapid adaptive acoustic acquisition with an in-session stimulus-level ladder and automated per-ear calibration. Level-dependent cochlear response growth and frequency-dependent phase delays constrain the individual acoustic transfer characteristics, allowing the reference model to be adapted through level-ladder normalization and tonotopic place stretching and shifting. Middle-ear transmission is independently characterized through the two-pass wideband tympanometric protocol. This strategy uses the ear’s own level ladder in place of prolonged signal averaging against a reference anatomy. Its feasibility was demonstrated computationally using a locked inversion model derived from one human temporal-bone anatomy and evaluated on five previously unseen anatomies. Automated per-ear adaptation recovered 169 of 210 focal lesions (80%) at a median characteristic-frequency error of 0.079 octave while reducing stray reconstructions by 81%, and the exact-scattering reconstruction, read through the reference anatomy, placed single lesions on unseen anatomies to a median 24 to 48 µm and separated lesion pairs 0.50 mm apart with no stray reconstruction in 88 intact-ear reads. These findings establish a computational basis for first-visit cochlear assessment without prior patient-specific anatomical information. The next step is the planned first-in-human feasibility study, the first-in-human route by which a patient-specific heart digital twin reached clinical ablation (*19*). The acoustic protocol is a non-invasive probe at 25 to 65 dB SPL. The audiogram that CWT computes from the cell map (2.6 dB median error) can be placed in the coordinates of the Human Hearing Atlas (*160*), which describe human hearing as a continuous five-dimensional space across 4.29 million audiograms and track within-ear change, half of which the severity average does not show.

Longitudinal assessment offers a complementary advantage: each patient’s earlier wavefield serves as an individualized reference against which subsequent measurements can be compared. Because the underlying cochlear macroanatomy, including duct length, modiolar geometry, and bony architecture, remains substantially stable between visits, within-patient differential reconstruction can suppress much of the anatomical uncertainty inherent in population-based reference models. After accounting for changes in probe coupling, middle-ear transmission, and physiological state, serial measurements can preferentially isolate evolving cochlear micromechanical abnormalities from stable individual anatomical characteristics. In the modeled longitudinal benchmarks, CWT detected progressive cellular deterioration in all 24 affected follow-up sessions while producing no false-positive findings in 108 unchanged regions. Operational readout interpretation follows three standardized safeguards. First, when neighboring defects lie closer than the regional reporting threshold (0.20 mm in the middle turn; achieved two-point resolution 0.30 mm), the engine outputs a single unresolved lesion complex reporting total spatial extent and cumulative cell loss rather than over-splitting peaks. Second, when a profound basal lesion attenuates wavefield energy reaching more apical places (structural acoustic shadowing), downstream low-frequency zones are annotated as “possibly shadowed” to prevent false interpretation of secondary apical loss. Third, because single-visit discrimination between strial metabolic exhaustion and an operating-point shift reaches 58 percent balanced accuracy, with zero cross-misclassification, strial decline is confirmed longitudinally over two visits against the ear’s baseline (strial factor to a median 0.004). Across all clinical modes, CWT is scoped to the middle ear and peripheral cochlea and is read alongside otoscopy, behavioral audiometry when obtainable, and neuroimaging when retrocochlear pathology is suspected. Together, these complementary operating modes position CWT as a potential platform for both initial diagnostic mapping and repeated, radiation-free assessment of cochlear integrity. Prospective applications include early detection of ototoxic or noise-induced damage, monitoring of residual hearing after cochlear implantation, and spatially resolved evaluation of treatment-associated functional recovery in gene therapy and hair-cell regeneration trials.

Adaptive acquisition is the organizing principle of the scan. The implemented loop aims each micro-burst at the candidate lesion places left by the previous measurement (R1.1). The same principle extends across the experimental controls. Frequency, level, suppression and static pressure act as controls, and electrocochleography adds a further observation channel: two cochlear states that respond alike at one level can differ in their compression across levels, an eardrum change and a cochlear change separate under a pressure sweep (R1.4), and a sensory and a synaptic loss separate in the electrical response (R1.3). The design objective is to choose the next measurement that best separates the remaining biological explanations, so acquisition time is spent where it resolves something.

CWT is best used as a staged examination rather than as a single image (fig. S14 and fig. S15). A 3 to 4 s adaptive screen of the whole cochlea releases the normal ear and hands a candidate zone to a longer exact-scattering read at 25 dB SPL (4 or 64 s of recording), whose two-point ceiling by turn sets what can be split; a zone the read cannot split is reported as one unresolved lesion complex with its boundaries and cell deficit, as radiology reports a nodule it cannot characterize (fig. S15). The compression ladder (1 s per chirp at 35, 45, 55 and 65 dB SPL) and the fused electrocochleography then say what is failing and how severely, and the ear’s own baseline says whether it is changing (fig. S14). Spatial resolution is the ceiling of the second stage, not the measure of the examination: the implant surgeon, the gene therapy trial and the ototoxicity clinic act on where the damage starts, which cell is failing and whether it moves between visits. Spectral inversion of decaying tails places the nine decaying ringing lesions to a median 34.4 µm without a separate chirp fit (read on opened records), and on a sealed master bank of 190 cross-model ears a dispatcher that routes ringing ears to acoustic listening ahead of exact scattering reads 127 of 190 ears correctly against 43 of 190 for exact scattering alone (exact McNemar *P* = 1.03 × 10^−25^).

##### Further translations

Mechanical discrimination of endolymphatic hydrops (Ménière’s disease; stapedial pre-load in 600 of 600 development evaluations across five other anatomies, severity in 2,400 of 2,400) and of third-window dehiscence (40 of 40 on DELTA in development; 20 of 20 on held-out ZETA with 0 of 140 false calls and the area order in 10 of 10) from stapedial fixation is established in silico and registered for the first-in-human feasibility study.

Because aminoglycosides and cisplatin damage the cochlear base first, the onset of a spontaneous high-frequency tone is a candidate early marker of ototoxicity that the first-in-human feasibility study can test.

#### S9.2 Fusion CWT-CT and Cochlear Implantation

##### Fusion CWT-CT coregisters functional wavefield maps onto clinical CT within 0.11 to 0.24 mm

Clinical CT and cone-beam CT resolve mineralized temporal-bone boundaries, mastoid surgical corridors, and metallic implant trajectories, but remain functionally blind to soft-tissue micromechanics, sensory hair-cell survival, and patient-specific tonotopy. Conversely, CWT extracts microscopic cellular viability and dynamic traveling-wave dispersion through the intact ear canal, but lacks radiographic visualization of the surrounding skull base. We formulate “Fusion CWT-CT”, an automated multimodal coregistration pipeline that projects non-invasive acoustic wavefield coordinates directly into patient-specific clinical CT voxel spaces (fig. S10).

The coregistration was evaluated across 22 paired clinical CT and high-resolution micro-CT human temporal bones from a public repository of 23 human bony labyrinths (*24*) (one specimen was excluded because its clinical CT label file in the public archive holds the raw scan in place of a segmentation). Clinical CT segmentations of the cochlear fluid lumen matched the coregistered micro-CT anatomical ground truth with a median Dice similarity coefficient of 0.944 (0.893 to 0.958) and a median surface distance of 0.075 mm. Basal-turn diameter A measured on clinical CT deviated from micro-CT by a median of only 0.071 mm, which shifts the basilar-membrane length derived from it by 0.25 mm (0.8% of total basilar-membrane length). Propagating this radiological segmentation variance alongside the acoustic wavefield localization error of single lesions across anatomies (24 to 48 µm, R1.1) yielded a cumulative 3D coordinate transfer budget of 0.11 to 0.24 mm for single focal lesions from 5 to 25 mm along the duct, with the duct length measured on CT; with the length computed from diameter A by formula, the budget is 0.39 to 1.86 mm. The functional onset of the basilar-membrane partition (*s* = 0) was co-localized to within 0.1 mm of the round window membrane on ALPHA, the OpenEar anatomy with a segmented round window, and the stapes footplate projected to within 0.49 mm of *s* = 0 in all eight OpenEar anatomies (*11*); the arc-length frame and the partition ribbon are given in the Supplementary Text.

Fusion CWT-CT addresses the critical vulnerability of two-dimensional radiological formulas: across the eight OpenEar temporal-bone cochleae, estimating basilar-membrane length from diameter A yielded a leave-one-out root-mean-square error (RMSE) of 2.38 mm (*r* = 0.56), an uncertainty that exceeds simply assuming the population mean length (RMSE 2.21 mm). Fusion CWT-CT replaces this geometric estimation with the patient’s measured duct length and overlays the surviving cellular boundaries directly onto Digital Imaging and Communications in Medicine (DICOM) surgical navigation consoles. In candidates for electric-acoustic stimulation (EAS) and hearing preservation surgery, the fused volume demarcates the physical millimeter boundary where surviving outer hair cells give way to sensory cell loss, defining patient-specific insertion limits to prevent traumatic array translocation. Post-operatively, coregistering the pre-operative CWT functional map with post-operative CT provides contact-by-contact verification of electrode position relative to surviving sensory tissue, allowing audiologists to align frequency allocation tables directly to the patient’s native tonotopy without relying on population-average Greenwood approximations (*55*).

Image-guided cochlear implant programming reconstructs the implanted cochlea from clinical CT: it segments the scala tympani, scala vestibuli and modiolus, localizes each electrode contact and assigns contact frequencies from a population place map (*161–163*). Its geometric layer is mature. Electrode contacts are localized to a mean 0.13 mm (maximum 0.36 mm) against micro-CT (*163*), and a two-level 3D U-Net segments the scalae and modiolus with Dice coefficients of 0.83 to 0.87 but with mean point-to-point surface errors of 0.52 to 0.54 mm (*161*), the correspondence measure that carries each contact onto intracochlear anatomy. A synchrotron-trained ensemble reaches Dice coefficients of 0.89 on clinical scans after training on 4,880 augmented scans (*164*), and automated segmentation of 648 clinical CT scans reconstructs the first 1.5 turns of the cochlea (*165*). Each of these pipelines returns the bony container and the metal array; none measures which sensory cells survive or where each frequency lies in the individual ear. Anatomy-based insertion inherits the same gap: in ten human temporal bones the basal contact reached its planned 8.25 kHz place within 0.06 ± 0.37 mm, a place computed from the duct length and a population frequency map (*166*), so the tonotopy itself remained an assumption (Table S26).

Fusion CWT-CT supplies the missing functional layer on the same CT volume (Table S26). A population place map misplaces 1 kHz by −0.23 to +2.81 mm (median +2.0 mm), or 0.06 to 0.65 octave, across the 12 builds of the six donor cochleae when each ear’s duct length is ignored, and a duct length taken from diameter A is no more accurate than the population mean. CWT places single lesions along the individual duct to a median 3 to 7 µm (24 to 48 µm across anatomies, R1.1) and carries them onto clinical CT within a coordinate budget of 0.11 to 0.24 mm, below the 0.52 to 0.54 mm point-to-point error of CT segmentation. Across 31 human temporal bones (8 OpenEar and 23 bony labyrinths), the three clinical CT dimensions A, B and H vary chiefly along one size mode (79 percent of their variance; two modes, 91 percent), the anatomical variation that the per-ear place stretch of CWT absorbs. Fusion CWT-CT overlays on the surgeon’s CT what image guidance alone cannot provide: surviving outer hair cells, the residual-hearing boundary for electric-acoustic stimulation and the patient’s own tonotopy, for contact-by-contact programming (Table S17; Fig. 4).

##### Radiation-free monitoring of cochlear implant injury, residual hearing, and cellular therapies

This study establishes the foundations for a physical millimeter longitudinal biomarker for regenerative medicine, ototoxicity surveillance, and the radiation-free quantification of surgical cochlear implant trauma. CWT establishes an in situ physical metric of mechanical damage through a reproducible spatial integral of fractional cellular survival (Methods), capable of resolving microscopic cellular ablation prior to macroscopic audiometric collapse. A 47-cell focal lesion that shifts the behavioral audiogram by an imperceptible 6 dB is resolved as 44 cells lost. Across serial longitudinal monitoring, CWT caught every single progressive cellular degradation (24 of 24 sessions) while registering zero false positives in unperturbed regions (0 of 108). Placing lesion centers to a median 3 to 7 µm and lesion half-widths to within 1 to 5 µm through the intact otic capsule, CWT delivers a non-invasive, radiation-free post-implantation diagnostic capable of mapping surgical insertion trauma and monitoring post-operative residual tissue preservation in real time. Counting against the ear’s own earlier recording transfers across all six anatomies: follow-up counts fall within 20 to 39 percent of the true loss, hold under probe re-seating, and intact follow-ups remain free of false detections (Supplementary Text).

#### S9.3 CWT and perilymph viscosity, spectroscopy, and biostasis

##### Spontaneous limit cycles demarcate lesion edges and track perilymph viscosity

Sharp, profound cellular lesions (such as more than 80 percent loss over less than 0.2 mm) drive the partition into self-sustained limit cycles. Of 73 lesioned ears recorded at 25 dB SPL, 39 rang: every narrow lesion pair at the base, 15 of 16 in the middle turn and none at the apex. The linearized partition predicts this ringing. In the six narrow lesions whose linear response grows without limit, through an unstable pole of the damaged partition, the growth frequency matches the ringing tone within one 25 Hz bin (5.40 to 5.60 kHz for 9 mm basal lesions, 2.15 to 2.175 kHz for 15 mm middle-turn lesions). Lesion-induced spontaneous otoacoustic emissions are thus standing-wave limit cycles set by the local poles of the damaged partition (*167, 84, 85*). Lesions of 90 percent loss over a 0.10 mm half-width triggered sustained limit-cycle tones in 9 of 9 lesioned ears, while their healthy twins sounded in 0 of 14 control recordings. In the development bank of every specimen, 22 of the 23 lesioned basal ears (half-widths 0.1 to 0.3 mm) drive the partition into a self-sustained oscillation rather than returning a linear echo; the one quiet lesion (half-width 0.3 mm, loss 0.3) is the same in every specimen and grows slowly instead. The steepness of the edge decides: for a flat 2 mm lesion at 50 percent loss, edges of 0.05 and 0.5 mm ring at 6.1 to 6.4 kHz and a 2 mm edge stays silent, so focal trauma and gradual degeneration report differently. The tone follows its lesion: in 13 of 13 lesioned ears it is sustained, agrees within 0.12 percent between two grids and is unchanged at a halved solver tolerance and time step, and with the ear held it falls by 0.75 to 0.83 Hz per µm of lesion shift at 9 mm and by 0.35 to 0.37 Hz per µm at 15 mm, matching 0.94 to 1.03 (9 mm) and 1.06 to 1.11 (15 mm) times the local Greenwood frequency-place derivative *df*_c_/*ds* (two DELTA ears). Under the CWT probe’s noise its frequency over 4 s is read to 0.004 µm at 9 mm and 0.001 µm at 15 mm of equivalent shift. The tone settles within 1 to 2 s after the chirp, and its frequency also rises about 80 Hz per 0.1 mm of lesion half-width, so it reports the shift of a known lesion of unchanged width and depth between visits.

A limit cycle at 2561.6 Hz, a single spectral line at 23.47 dB SPL with drift of at most 0.006 Hz, fell monotonically by 0.0505 Hz per 1 percent increase in perilymph viscosity; from 1 s of simulated recording at the modeled noise floor of the CWT probe, viscosity changes of 0.19 percent were resolved. Changes in perilymph protein content, inflammatory exudate or cellular debris associated with labyrinthitis, acoustic neuroma or blood-labyrinth barrier breakdown can thus be followed over time without surgical fluid aspiration.

##### Perilymph limit-cycle readout and two-dimensional cochlear spectroscopy

The viscosity readout follows a stable spontaneous line, offered in the model by a small singing patch on all 30 bones and falling monotonically with viscosity on 28 of 29, so in patients it applies to ears with a stable spontaneous otoacoustic emission. Across 29 bones, a single exam detects a ×1.02 viscosity change at an AUC of 0.609, so viscosity is read serially within one ear. A 5 percent change of the annular ligament moved the line by up to 0.14 Hz on 28 of 29 bones (0.99 Hz on one), so middle-ear and efferent drift is controlled or deconvolved; across annular-ligament stiffness of 0.80 to 1.30 times, the lesion tone moves by at most 0.31 µm of equivalent edge shift at 9 mm and 1.56 µm at 15 mm, with no mode hops.

Beyond static viscosity, perilymph density shifts the same limit-cycle oscillator 31-fold more strongly (−1.56 Hz per 1 percent, resolving 0.0061 percent of density), so one line reads density and viscosity together, and paired-pulse phase-cycled spectroscopy isolates nonlinear rephasing cochlear echoes at 1.95 to 1.99 times pulse spacing (10.6 to 36.9 dB above the probe floor on one model ear after 13.3 s; on twelve further model ears at 1.96 to 2.00 times the spacing in intact ears and 1.88 to 1.95 times in lesioned ears, all 60 points 7.4 to 36.9 dB above the ER-10X floor), opening two-dimensional cochlear spectroscopy: cross-peaks carry the emission frequency (slopes 2.02 and 1.97), and a ×0.8 coupling change at the 1 kHz place moves only the 1 kHz echo (0.55 ms earlier), leaving the 2 kHz diagonal and cross pair unchanged to 0.05 dB and 0 ms. The two-place interaction map read from the ear canal registers stiffness steps of ×1.2 and ×0.8 over 0.5 mm (28 of 28 and 15 of 28 place pairs beyond 6 dB on one model ear, both stepped ears ringing), and acoustic sources at the vestibule as small as 0.37 to 1.1 mPa are heard from the ear canal from 0.5 to 4 kHz (13.3 s at the ER-10X floor), with the full three-dimensional ear within 1.52 dB of the engine.

##### Biopreservation and labyrinthine fluid characterization

The frequency of a spontaneous cochlear limit cycle gives a physical characterization of the labyrinthine fluid, resolving perilymph viscosity changes of 0.19 percent from 1 s of recording (CWT and perilymph viscosity).

##### The compression slope separates reversible motor silencing from permanent hair-bundle loss during cryoprotectant perfusion

CWT monitors outer-hair-cell electromotility in real time during cryoprotectant perfusion and washout (Table S13). With graded perilymphatic perfusion of a dimethyl sulfoxide (DMSO)-like cryoprotective agent (0 to 15 percent v/v) measured with 3 to 4 s bursts, the viability compression slope tracks concentration monotonically (0.087 at 0 percent, 0.149 at 2 percent, 0.621 at 5 percent, 1.000 at 10 and 15 percent). After washout from 5 percent the ear returns exactly to baseline (slope 0.087, cochlear microphonic 1.00/1.00/1.00 at 1, 2 and 4 kHz); after washout from 15 percent the slope stays at 0.376 and the microphonic at 0.70/0.64/0.58, marking permanent hair-bundle loss. CWT thus separates reversible motor silencing from permanent hair-bundle loss, a non-destructive viability assay for organ-banking and cryopreservation protocols.

#### S9.4 Intracranial Pressure Telemetry and CWT and spaceflight

##### Non-invasive intracranial pressure telemetry through the stapedial annular ligament

Perilymph-cerebrospinal fluid hydrodynamic continuity through the cochlear aqueduct was coupled to the stapedial annular ligament on 3D human temporal-bone geometries from cone-beam CT and optical micro-slicing, scaling its stiffness from ×0.70 to ×6.50 (true intracranial pressure changes of −6.0 to 28.0 mmHg). CWT mathematically inverted the middle-ear transfer matrix (T_ME_^−1^) and decoupled tympanic membrane compliance from stapedial annular-ligament stiffness with umbo laser Doppler vibrometry, reducing the rms cochlear impedance error behind a stiff ligament from 93.0% to 0.3% in 14 development ears. ICP telemetry across 100 virtual crew members, hypobaric cabin air and ISS cabin noise is reported under CWT and spaceflight (fig. S9).

##### Intracranial pressure telemetry across the virtual crew

CWT resolves stapedial annular-ligament stiffening (×1.00 to ×3.00, 0.16 percent stiffness resolution in development; about 1.1° phase shift at ×1.5) decoupled from eardrum compliance. The cardiac pressure pulse is followed through a 5 Hz aqueduct on the reader’s fitted anatomy (correlation 0.86; 97 percent of compliance classes right).

Across 100 virtual crew members read blind in both ears on five temporal-bone anatomies, with the readers frozen on DELTA, tilt-calibrated stapedial wavefield tracking recovers intracranial pressure changes to a mean absolute error of 1.49 mmHg (bias −0.87 mmHg, 95 percent limits of agreement −9.54 to +7.81 mmHg; without the tilt-table calibration, the population reader reaches 3.02 mmHg against 10.46 mmHg for the DPOAE phase). On the development arm on the sealed crew’s anatomies, reading the left and right ears apart and averaging them narrows the error to 0.53 mmHg (0.72 mmHg in a single ear), the two ears acting as independent channels (a ±200 daPa tympanometric sweep in one ear reaches the other cochlea as at most 1.9 × 10^−3^ mmHg), and across aqueduct gains *g* of 0.4 to 1.0, each person’s tilt-table calibration holds it at 0.43 to 1.41 mmHg.

The acoustic readout detects the Earth day-night hydrostatic cycle in 97.0 percent of persons at a 5 percent false-flag rate against the flat flight profile (night-day amplitude +5.93 mmHg against +6.45 mmHg true), reads countermeasure pressure drops down to 1.50 mmHg in 80 percent of persons, tracks overnight lower-body negative pressure to a mean absolute error of 1.04 mmHg and detects a sustained 3.0 mmHg rise in 89 percent of persons by flight day 7, across a median reading range of 0.0 to 93.8 mmHg (per person, lower edge 0.0 to 18.5 and upper edge 65.7 to 211.6 mmHg); the umbo velocity, an in-silico reference (laser channel) that is not part of the device, detects the cycle in 100.0 percent and drops of 1.00 mmHg.

##### Spaceflight-associated neuro-ocular syndrome results

CWT systematically superseded the physical failure modes that blinded conventional OAEs during orbital testing. The inverted middle-ear transfer matrix (T_ME_^−1^), which decouples tympanic membrane compliance from stapedial annular-ligament stiffness, separates stapedial loading from middle-ear pressure, the ambiguity of the NASA Fluid Shifts trial (*109*): CWT isolates true perilymphatic back-pressure from the negative middle-ear pressures (−100 daPa) and Eustachian shifts that induced false 9.0° phase shifts during astronaut LBNP sessions.

Across 100 virtual crew members read blind in both ears, tilt-calibrated stapedial wavefield tracking recovers ICP changes to a mean absolute error of 1.49 mmHg, and to 0.53 mmHg on the development arm with both ears read apart and averaged, and detects the Earth day-night hydrostatic cycle in 97.0 percent of persons at a 5 percent false-flag rate (upper bound of the incompressible round-window model; three-dimensional anchor with a compliant round window, 3.78 mmHg, limits about ±9 mmHg).

Spaceflight click OAEs suffered high band rejection from ambient acoustic interference. Across hypobaric cabin air down to 56.5 kPa, including a −100 daPa middle-ear pressure transient, CWT detects 35 to 38 of 60 lesions (40 of 60 at sea level), with 0 of 12 intact ears silent (9 of 12 at sea level); under continuous 72 dBA ISS cabin noise, above the 45 to 55 dB(A) clinic rooms in which a noise-only bound holds the 64 s middle-turn two-point separation at 57 to 86 µm, single-session detection is 14 to 16 of 60 lesions (0 to 1 of 60 with a leaky seal), specifying sealed-tip attenuation and acoustic shielding for high-noise cabin operation. In-canal directional wave separation and forward-pressure calibration restricted astronaut probe re-insertion drift (±1.5 mm) to a 112 ns median delay shift (395 ns at most).

Dynamic physiological perturbations, including cardiac pulsatility (±5% to 30% ligament fluctuations) and postural hydrostatic swings up to ×8, preserved cochlear lesion detection (35 of 36 under cardiac cycles and 29 to 31 of 36 at ×4 to ×8 posture), while postural shifts of ×4 or more register as a changed middle ear in the joint readout. CWT provides a non-invasive readout of stapedial loading to test whether chronic, sub-clinical ICP elevation drives optic disc edema and SANS in long-duration astronauts.

Spaceflight perilymph hypertension and apical outer-hair-cell loss were compared on the audiogram of six anatomies (coarse builds). Apical outer hair cell losses raise thresholds by 5 to 16 dB at 250 to 1,000 Hz. For 14 of 24 such losses, an annular-ligament stiffening of ×2.51 to ×6.36 (42.9 to 72.8 mmHg at an aqueduct gain of 0.6) gives the same shift there, and 10 lie beyond the tested grid. In the noise-free model the matched pairs differ by 0.39 to 1.35 dB at 2 kHz, 0.27 to 0.87 dB at 4 kHz, 0.06 to 0.28 dB at 8 kHz and 0.20 to 0.69 dB at the eardrum, which the outer hair cell loss leaves unchanged; separating them on one exam is not tested.

##### Comparison with conventional otoacoustic emissions for spaceflight ICP monitoring

Conventional OAEs (such as the Otodynamics Otoport used by Jasien et al. on the ISS (*109*)) are fundamentally constrained as ICP monitors because they rely on scalar ear-canal pressure measurements. Consequently, they aggregate all intervening middle- and inner-ear mechanical transfers into a single compound phase metric, precluding source-specific differentiation when phase variations occur.

Cochlear Wavefield Tomography offers five capabilities that conventional OAEs cannot provide for spaceflight ICP monitoring (Table S27).

###### Limitation of conventional OAE

In Jasien et al. (*109*), astronauts using LBNP on Flight Day 150 showed a significant 9.0° OAE phase shift (*P* = 0.01). However, the NASA team could not claim this was an ICP decrease because middle-ear cavity tension also changes in space, producing an identical 9° shift. Conventional OAE is physically blind to whether the eardrum or the brain caused the shift.

###### Wavefield tomographic formulation

CWT incorporates a joint two-port middle-ear solver within the CWT Reader Engine. CWT runs wideband tympanometry sweeps (or umbo tracking), measures the eardrum’s acoustic impedance and mathematically subtracts the middle-ear transfer matrix (T_ME_^−1^).

###### Mechanistic outcome

CWT isolates the stapedial annular ligament stiffness alone. If cabin decompression (−100 daPa) or Eustachian tube dysfunction stiffens the eardrum, CWT with umbo laser Doppler vibrometry reads the eardrum and the ligament apart, so that the phase shift tracks stapes loading (rms cochlear impedance error behind a stiff ligament, 93% to 0.3% in 14 development ears); without this middle-ear correction, a −100 daPa middle-ear pressure moves the calibrated intracranial pressure read by a median −2.43 mmHg.

###### Limitation of conventional OAE

As noted by Jasien et al. (*109*): “Each subject’s conglomerate OAE response… was used as the arbitrary zero value… they do not produce an absolute ICP value in units of pressure.” Conventional OAE only gives a relative, unitless drift against an arbitrary baseline.

###### Biophysical deconvolution

CWT models the forward fluid-structure physics of the inner ear. With the addition of a stapes force track, CWT does not treat the phase as an arbitrary statistical biomarker. It directly calculates the mechanical compliance and restoring force of the annular ligament, allowing backscattered phase gradients to be translated into physical pressure estimates (through the DPOAE reference slope of about 4° per mmHg (*168*), pending human calibration) rather than unitless degrees.

###### Limitation of conventional OAE

Click-evoked OAEs are weak signals close to the acoustic noise floor. In the ISS environment, Jasien et al. (*109*) were required to exclude 43 frequency bands and 13 entire recording sessions because the signal-to-noise ratio fell below 6 dB.

###### Wavefield tomographic formulation

In the sensitivity trials, when probe noise was increased by +6 dB, conventional TEOAE fell from an AUC of 0.889 to 0.822, whereas CWT’s directional wavefield reconstruction maintained an AUC of 0.959 (*P* = 0.001) at laboratory seating with an absorbing probe, scored against the 20 dB audiogram.

The spaceflight trial specifically stress-tests the algorithm against 72 dBA of continuous ISS ambient cabin noise through a standard foam tip. Because CWT uses phase-coherent back-projection across multi-level chirps rather than raw time-domain click averaging, it extracts coherent traveling-wave reflections buried beneath ambient station noise.

###### Limitation of conventional OAE

In microgravity an ear probe cannot be held perfectly still. Small shifts in insertion depth alter standing waves in the ear canal, mimicking ICP phase shifts. NASA performed duplicate insertions and excluded datasets in which stimulus levels drifted by >2 standard deviations.

###### Wavefield tomographic formulation

CWT utilizes in-canal vector wave separation (P^±^(t) = 0.5[P(t) ± Z U(t)]) and forward-pressure calibration.

CWT demonstrated that re-seating the CWT probe across a 1.5 mm positioning window induced a median delay shift of only 112 ns (395 ns at most). CWT algorithmically separates probe depth changes from internal cochlear phase shifts.

###### Limitation of conventional OAE

OAEs depend entirely on active OHC biological amplification. If an astronaut experiences temporary threshold shifts or hair-cell fatigue from loud spaceflight machinery, OAEs shrink or disappear entirely, and OAE-based ICP tracking stops.

###### Wavefield tomographic formulation

CWT separates active nonlinear hair cell amplification from passive mechanical boundary conditions. Even when hair cells are damaged or dead, the structural impedance step is mapped tomographically. CWT can detect and quantify cellular fatigue (cytometry) while continuing to measure passive fluid and stapes boundary pre-stress independently.

Table S27 gives the summary comparison.

Conventional OAE yields an uncalibrated scalar metric vulnerable to confounding from Eustachian tube opening, swallowing transients and probe repositioning. CWT provides a deterministic physical deconvolution engine that isolates the stapes footplate from the rest of the ear.

#### S9.5#CWT and targeted acoustic wavefield focusing

##### Digital twins of the untreated organ as control arms

A digital twin of the untreated organ can serve as its own control arm: in ex vivo human lungs it reached with 6 treated cases a result that would have required 18 with a conventional control cohort (*169*), and single-cell immune digital twins compare the treated and untreated course of the same patient in pregnancy, where clinical trials face ethical barriers (*170*).

##### Focusing through the skull

Through the human skull the focusing signal is computed from the patient’s own CT rather than measured inside the head, restoring the focus within 1 mm through human skulls (*171, 172*).

##### Targeted Acoustic Wavefield Focusing concentrates basilar-membrane motion on a chosen cochlear location

In Targeted Acoustic Wavefield Focusing, the CWT probe that reads the cochlea also drives it at a chosen place. For a target section, the TAWF ear-canal stimulus was computed from the basilar-membrane velocity of that section after a low-level click at the CWT probe (Methods). It was played through the ear canal and middle ear into the nonlinear, active time-domain engine of the DELTA anatomy, beside a logarithmic chirp (0.1 to 10 kHz, 20 ms) and a tone at the target’s characteristic frequency, at equal acoustic energy and, separately, at equal peak ear-canal pressure (Table S9). Three targets spanned the duct: 8.40 mm from the stapes (*s*/*L* = 0.25, characteristic frequency 6.07 kHz), 15.11 mm (0.45, 2.22 kHz) and 23.50 mm (0.70, 0.56 kHz). At 30 dB SPL the TAWF stimulus placed the peak of basilar-membrane motion within 10 to 79 µm of each target, with spots of 0.33, 0.75 and 0.75 mm at half maximum and no section farther than 1 mm from the target moving above half the target’s peak. At equal energy its target velocity exceeded the chirp’s by 20.3, 12.4 and 15.5 dB and the tone’s by 7.1, 2.0 and 0.8 dB from base to apex, and the chirp’s largest motion lay 5.99 mm apical of the basal target and 9.12 mm basal of the apical one. For the same energy the TAWF stimulus reaches a higher peak pressure (39.6 against 33.6 dB SPL for the tone at the basal target), so the comparison was repeated at equal peak ear-canal pressure: TAWF then exceeded the chirp by 14.0, 10.4 and 14.4 dB at 30 dB SPL. Its advantage over an equally loud pure tone at the characteristic frequency, the spatial benchmark of cochlear excitation since von Békésy (*173*), is confinement. A pure tone has a single frequency and builds its traveling wave through the partition basal to its peak; the TAWF stimulus delays each frequency by its own transit time, so that its components add in phase at the target. At 50 dB SPL, where the cochlear amplifier compresses, the TAWF spot at equal peak pressure was 2.8 times narrower than the tone’s at the basal target (1.33 against 3.73 mm), and the sections farther than 1 mm from the target moving above half the target’s peak fell 6.1-fold, from 402 to 66 (14.5 to 2.4 percent). In the middle turn (15.11 mm, 2.22 kHz) they fell 10-fold, from 31 to 3 (spot 1.34 against 1.53 mm), and at the apex from 9 to none (1.51 against 1.73 mm). TAWF operates at 30 to 50 dB SPL, where it confines motion up to 10-fold better than an equally loud tone at the characteristic frequency. In the middle turn the TAWF peak stayed within 0.08 and 0.32 mm of the target at 30 and 50 dB SPL. The computation carried to the other anatomies. Computed on each ear’s own model, the TAWF stimulus reproduced the DELTA result on ALPHA and EPSILON at all three targets and on ETA at the basal target: at 30 dB SPL it exceeded the chirp’s target velocity by 13.9 to 20.6 dB and the tone’s by 0.7 to 6.7 dB, with the peak within 80 µm of every target. Computed once on DELTA and played unchanged into ALPHA and EPSILON, whose targets lie 0.86 to 2.85 mm from their place in DELTA, it placed the peak within 80 µm of each target of the receiving ear at 30 dB SPL, exceeded the chirp by 13.9 to 18.5 dB and the tone by 0.7 to 3.6 dB, and reached a target velocity at most 2.0 dB below that of a stimulus computed on the receiving ear itself. At 50 dB SPL the basal spot was narrower than the tone’s in every anatomy (1.04 to 1.89 against 1.97 to 3.63 mm). The 0.33 mm spot spans about 130 outer and 33 inner hair cells at 400 and 100 cells per mm, the scale of a single lesion resolved by the read (R1.1): the cochlea’s own dispersion acts as the focusing lens, and the ear canal as its port. Played through the full three-dimensional middle ear of the DELTA reference model (solid eardrum and ossicles with their ligaments and joints), the basal TAWF waveform drove the stapes to a peak velocity of 5.6 × 10^−8^ m/s against 8.2 × 10^−8^ m/s through the lumped middle ear (−3.3 dB). Heart digital twins carry computed targets into clinical ablation (*19*); here the ear canal carries a computed stimulus to a chosen cochlear place.

For the transport consequence, the computed basilar-membrane velocity was coupled to a one-dimensional advection-diffusion-clearance equation along the duct with a round-window source (Methods; Table S10). With the streaming speed taken as (3/4)|*v*|²/*c* and *c* the local phase speed of the traveling wave, TAWF at the basal target produced a steady streaming speed at the target of 0.29, 0.95 and 1.46 nm/s at 30, 50 and 70 dB SPL; the bulk sound speed of perilymph gives values about a thousandfold smaller. The local Péclet number over the spot stayed below 1, at most 0.28 for an AAV-sized particle under TAWF. After 24 h of continuous playback the AAV concentration at the target was 1.00 to 1.11 times its diffusion-only value under TAWF, and dexamethasone was unchanged to within 0.3 percent. At these levels transport stays diffusion-limited, and an AAV-sized particle reaches 1 × 10^−10^ of the round-window concentration at 8.40 mm after 72 h by diffusion alone. The same bound makes the imaging itself non-perturbing: at 30 to 70 dB SPL even 24 h of continuous playback changed the solute concentration at the target by at most 11 percent, and a diagnostic read lasts seconds. Because the streaming speed grows with the square of the local velocity, the three-dimensional boundary-layer streaming field, computed directly with Nyborg boundary slip at the basilar membrane, raises the AAV Péclet number at the apical target (23.51 mm) to 19.6, 94.5 and 799 at 70, 80 and 90 dB SPL (206 at 90 dB in one dimension; peak interior streaming speed 3.99 × 10^−6^ m/s, within 0.6 mm of the target) in a streaming cell of 5.9 to 8.2 mm, yet target exposure stays at 0.993 times diffusion for AAV and 1.029 times for dexamethasone after 24 h at 90 dB (1.037 times in concentration), with basal exposure unchanged to four digits, and a 24 h particle walk brings 0 of 100,000 AAV particles within 2 mm of the target with or without 90 dB time-reversed playback (root-mean-square travel 1.86 mm); halving the mesh raises the streaming peak by 7.65 percent, so the reported Péclet numbers are lower bounds. The tested protocols stayed far inside occupational exposure limits: a 10 min session of the basal TAWF stimulus played back to back at 70 dB SPL gave an A-weighted equivalent continuous level (L_Aeq_) of 67.1 dB(A), an 8 h-normalized exposure of 50.3 dB(A) and a C-weighted peak of 77.8 dB, below every onset level of the ISO 1999 model of noise-induced threshold shift, and the acoustic power entering the ear (4 × 10^−12^ W) bounds the heating at 4 × 10^−10^ K. In a compartment model of tissue uptake, no stimulus raised uptake at the target above 1.10 times its diffusion-only value after 1 h, against a registered twofold criterion, and the largest shear along the duct at any level run was 0.033 Pa. Focused audio-band motion is therefore a spatial actuator and not a drug-delivery route at these levels.

Patient-specific aim rests on a model ear and the duct length from the patient’s clinical CT (R3). The lesion’s own echo, used as a model-free time-reversal beacon (*56*), landed on 6 of 72 targets (median landing error 2.30 mm), so aim does not yet come from the echo alone.

##### Time-reversal actuation and the traveling-wave tail

Since von Békésy’s measurements, excitation of a chosen place on the basilar membrane has been understood through the pure tone: a single frequency builds a traveling wave that enters at the stapes and moves the partition basal to its peak on the way (*173*). A pure tone has no temporal degrees of freedom with which to shape that path. The TAWF stimulus has them: it is the target section’s own impulse response reversed in time, so each frequency leaves the CWT probe early by its transit time to the target and all of them add in phase there, the matched filter of time-reversal acoustics (*56*). A single ear-canal transducer is enough because the cochlea is a low-loss waveguide whose boundaries return the field, the setting in which one channel time-reverses as a full array would (*174, 175*), and because a broadband time-reversed field averages over the disorder of the medium it crosses (*176*). In the engine this gave, at equal peak ear-canal pressure and 50 dB SPL, 6.1 times fewer sections more than 1 mm from the target moving above half the target’s peak at the base (66 against 402) and 10 times fewer in the middle turn (3 against 31), with a 2.8 times narrower spot at the base (Table S9).

##### Drug transport, streaming and exposure under targeted focusing

As a bound on drug transport, the focused motion left round-window solute transport diffusion-limited at 30 to 70 dB SPL (1.00 to 1.11 times diffusion at the target after 24 h, at most 1.10 times in tissue after 1 h; unfocused tones, noise and clicks likewise leave small-molecule delivery diffusion-limited up to 100 dB SPL, at most 1.0074 times diffusion at the 1 kHz place after 1 h). Extending TAWF to 90 dB SPL continuous apical drive, in one-dimensional transport and in three-dimensional Stokes streaming on the reference mesh, raised the local Péclet number to 206 (one-dimensional) and 799 (three-dimensional; peak streaming speed 3.99 × 10^−6^ m/s) within occupational exposure and thermal limits (L_EX,8h_ at most 75.0 dB(A) up to 100 dB SPL; heating at most 2.6 × 10^−8^ K) while the streaming cell stayed confined to 8.2 mm, so apical uptake from the round window stayed at 0.99 times diffusion for AAV and 1.03 times for dexamethasone after 24 h, against a registered twofold criterion; focused audio-band sound therefore neither propels a drug nor perturbs drug kinetics during a diagnostic read (Table S9; Table S10).

---

**Fig. S1.**
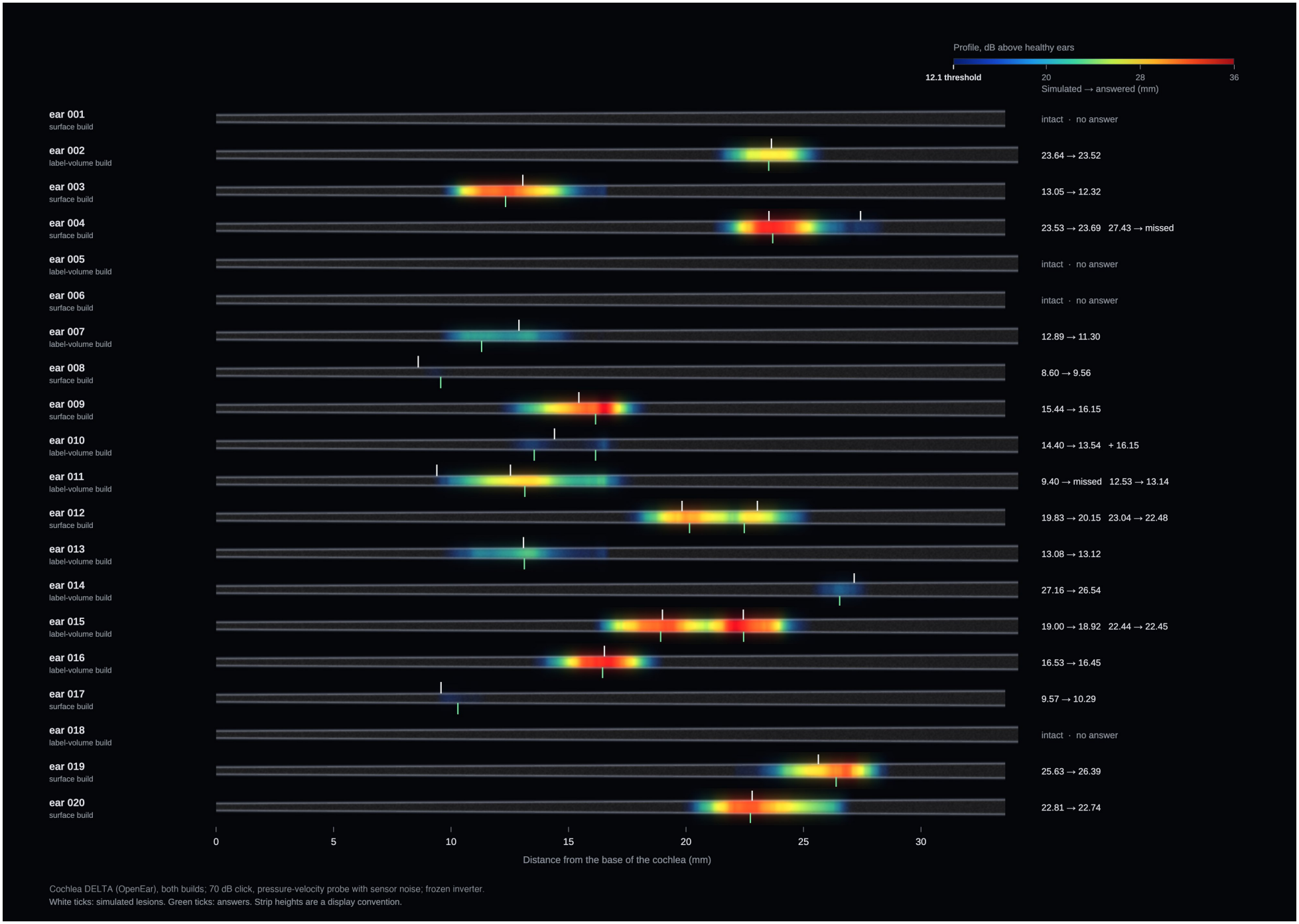
Back-projected tomographic profiles of 20 virtual ears reconstructed by the locked CWT Reader Engine. All 20 ears of the 3,063-section development bank, with open ground truth: 4 intact, 12 with one lesion and 4 with two, on both builds of cochlea DELTA. Each strip shows an ear’s back-projected profile of the 70 dB click above threshold, at its own basilar-membrane length; white ticks, true lesions; green ticks, places answered by the locked CWT Reader Engine. Lesions were matched to answers one answer per lesion within 2 mm: 18 of 20 lesions were placed within 2 mm and 17 within 1 mm (median error 0.58 mm); 4 of 4 intact ears returned no answer; 1 stray answer. Strip height is a display convention.

**Fig. S2.**
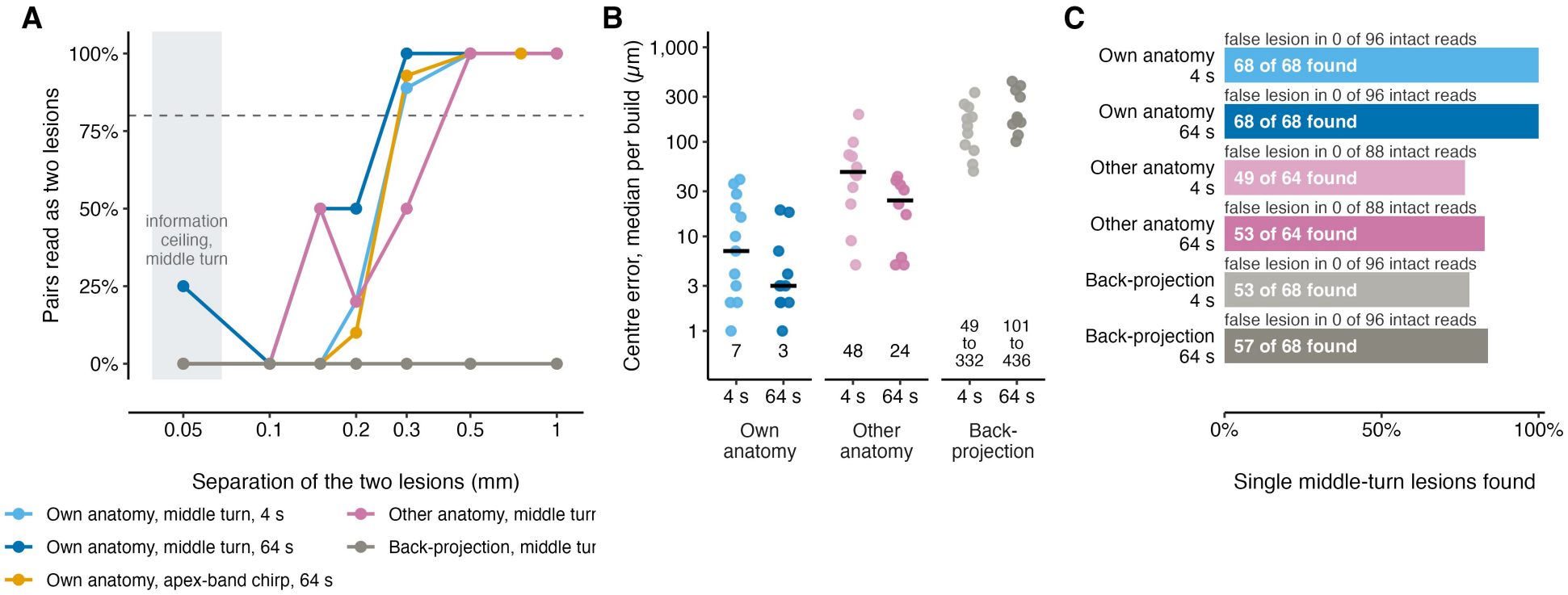
Validation of the exact-scattering reconstruction on the sealed bank. Sealed bank of 480 ears on 12 builds of the six donor cochleae (40 ears per build, each with its intact twin), recorded at 25 dB SPL with a broadband chirp and an apex-band chirp, read after 4 and 64 s of recording with two noise draws and scored once. Own anatomy: each build read with its own model. Other anatomy: the eleven other builds read through the reference model of DELTA without retraining. Back-projection: the same broadband recordings read by wavefield back-projection. **(A)** Share of lesion pairs read as two lesions against their separation; dashed line, 80 percent; shaded band, the information ceiling of the middle turn (39 to 68 µm). Middle-turn pairs 0.30 mm apart are separated in 16 of 18 reads after 4 s and 18 of 18 after 64 s with the patient’s own anatomy, apical pairs 0.30 mm apart in 13 of 14 with the apex-band chirp, pairs 0.50 mm apart in 6 of 6 through another anatomy, and no pair by back-projection. **(B)** Median center error of single middle-turn lesions on each build (points), with the pooled median (bar, value in µm below; back-projection, range over builds): 7 µm after 4 s and 3 µm after 64 s with the patient’s own anatomy, 48 and 24 µm through another anatomy; back-projection places the same lesions to tenths of a millimeter. **(C)** Single middle-turn lesions found and intact-ear reads that returned a false lesion.

**Fig. S3.**
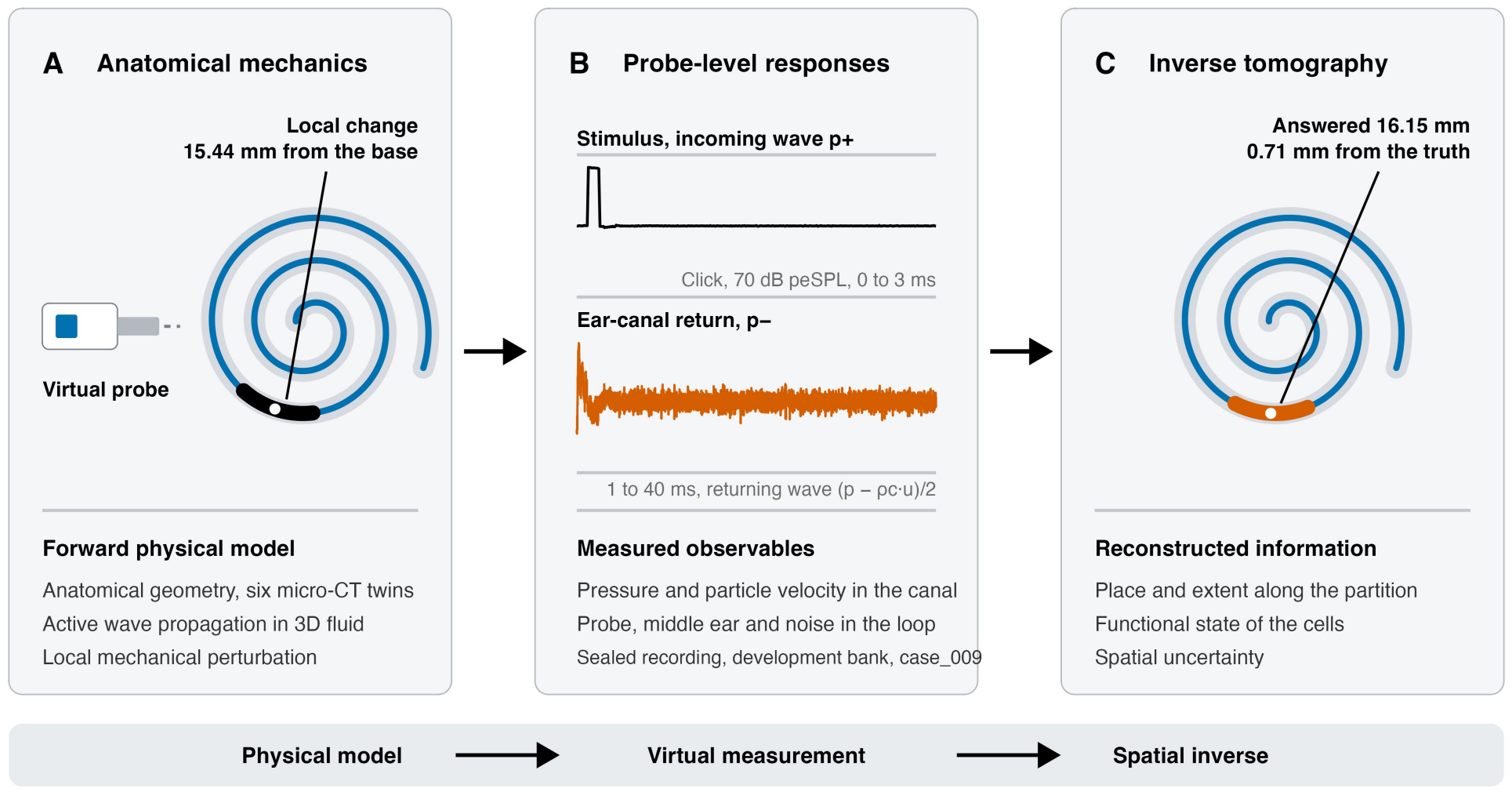
Physical principle of Cochlear Wavefield Tomography, schematic. **(A)** The forward system: a virtual ear-canal probe drives a human cochlear digital twin (partition in blue) whose active partition carries a local change of outer hair cell function, here 15.44 mm from the base (black segment). **(B)** What the probe measures: the incoming wave of one representative sealed development recording (70 dB peSPL click, 1,000 presentations; black) and its ear-canal return (vermilion), separated in the canal as p± = (p ± ρc·u)/2 from pressure and particle velocity. **(C)** The CWT Reader Engine estimates place and extent from the returning wavefield; the locked CWT Reader Engine localized the lesion to 16.15 mm (vermilion segment). The spiral is schematic; places and traces are real.

**Fig. S4.**
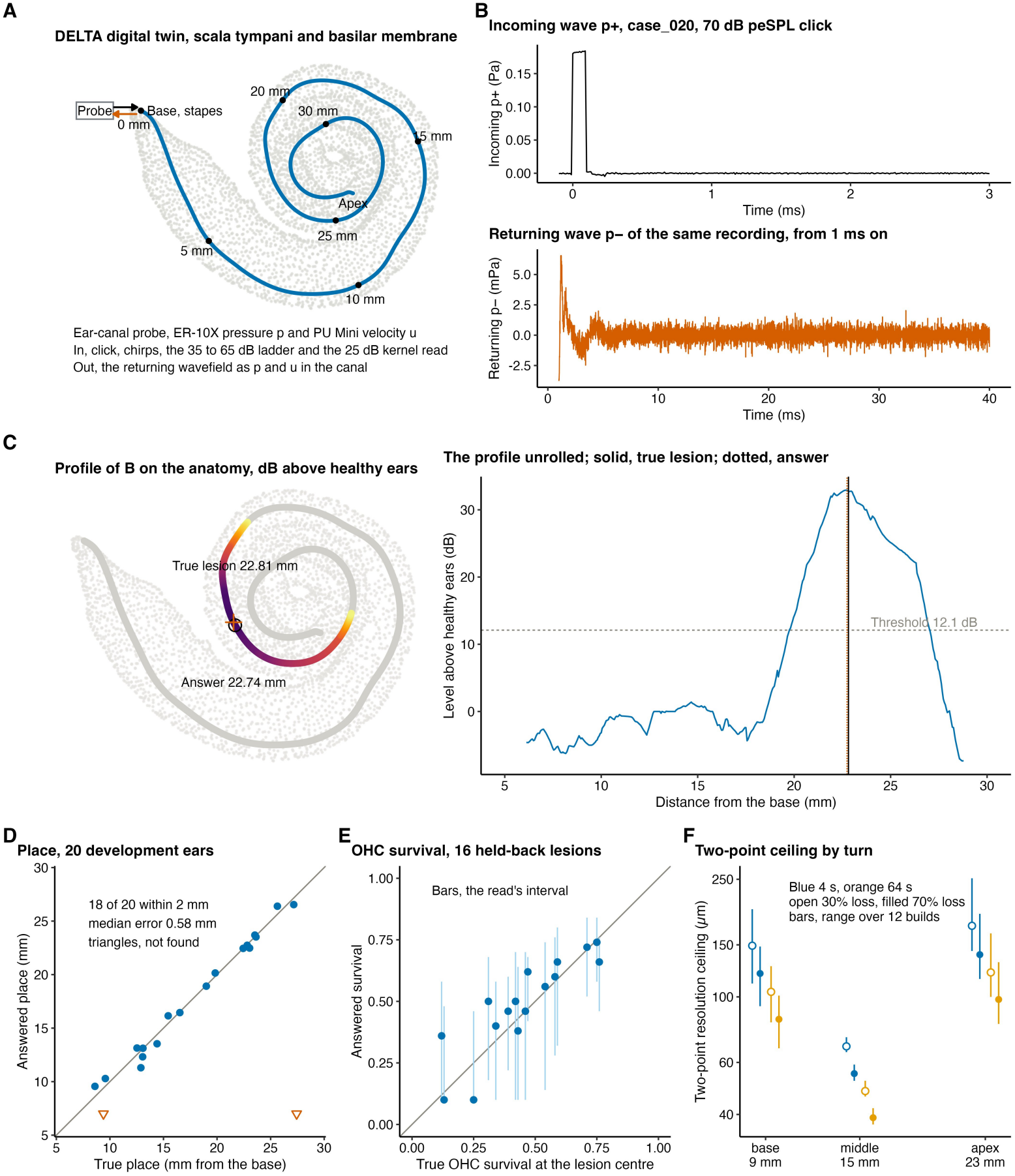
Physical principle and cochlear tomography. **(A)** DELTA digital twin (OpenEar; cone-beam CT and optical micro-slicing): scala tympani in gray, basilar membrane in blue, marked every 5 mm from the base; the virtual probe drives the base and records the returning pressure and velocity. **(B)** One representative sealed development recording (70 dB peSPL click, 1,000 presentations): incoming wave in black, returning wave in vermilion, separated as p± = (p ± ρc·u)/2. **(C)** The locked CWT Reader Engine’s profile of that recording, in dB above healthy ears, on the anatomy and unrolled; the true lesion at 22.81 mm is localized to 22.74 mm. **(D)** Estimated against true place, 20 development ears: 18 of 20 lesions within 2 mm, median error 0.58 mm. **(E)** Outer hair cell survival estimated from the 35 to 65 dB SPL ladder against truth, 16 held-back lesions; bars, the reconstruction’s interval. **(F)** Two-point resolution ceiling by turn (12 builds, pressure channel, 35 dB SPL); blue 4 s, orange 64 s; open 30 percent, filled 70 percent loss: 55 to 68 µm in the middle turn at 4 s (39 to 48 µm at 64 s), 120 to 149 µm at the base, 139 to 174 µm at the apex.

**Fig. S5.**
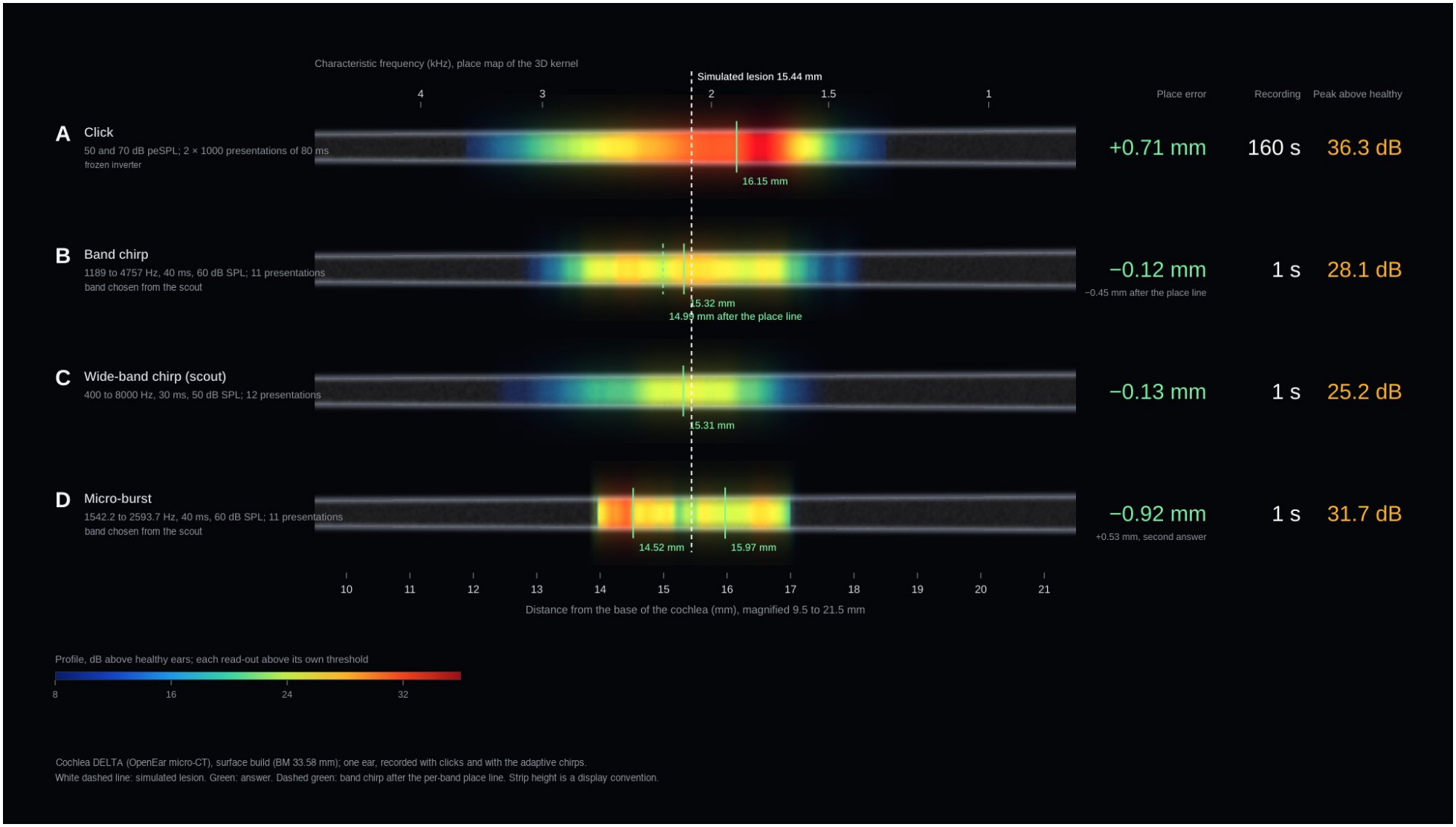
Spatial resolution and localization accuracy across acoustic stimulus protocols in a virtual cochlea. Focal OHC lesion at 15.44 mm (half-width 0.50 mm, 64% motor depletion; dashed line). **(A)** Broadband clicks (50 and 70 dB peSPL; 2,000 presentations, 160 s): a 6.61 mm point-spread envelope (11.89 to 18.50 mm) peaks apically (16.51 mm) and answers 16.15 mm (+0.71 mm) against a calibrated baseline. **(B)** Calibrated band chirp (1189 to 4757 Hz; 11 presentations of 40 ms in 90 ms windows, 1 s) peaks at 15.35 mm and answers 15.32 mm (−0.12 mm); the calibrated frequency-to-place line moves it to 14.99 mm (−0.45 mm; dashed green tick). **(C)** Wideband scout chirp (400 to 8000 Hz; 12 presentations of 30 ms in 80 ms windows, 1 s) peaks at 15.41 mm, answers 15.31 mm (−0.13 mm) and sets the micro-burst band. **(D)** Targeted micro-burst (1542.2 to 2593.7 Hz; 11 presentations of 40 ms in 90 ms windows, 1 s) on the scout estimate rises 31.7 dB above healthy and returns 14.52 mm (−0.92 mm) and 15.97 mm (+0.53 mm). With 1 s each, band chirp and scout place the lesion within 0.13 mm, five to six times closer than 160 s of clicks.

**Fig. S6.**
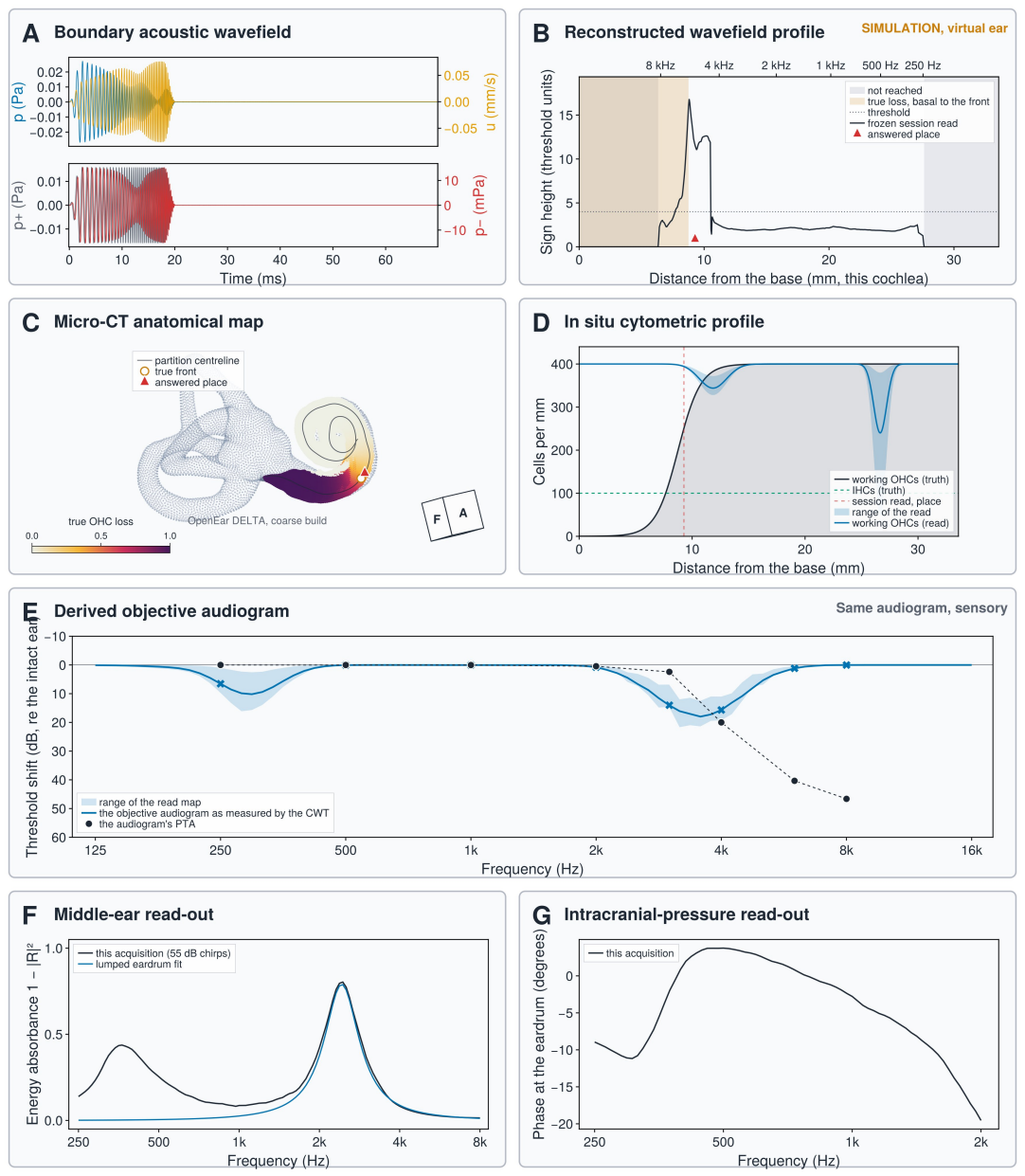
The sensory ear of a matched pair with the same audiogram. Same audiogram, different physiology, the sensory ear: a basal front at 8.76 mm set for a 20 dB shift at 4 kHz. **(A)** Ear-canal pressure p(t) and particle velocity u(t) of the mid chirp (chirp mid, 55 dB SPL, 1000-4000 Hz in 20 ms, 70 ms record) at the probe, and their forward and backward waves p± = (p ± ρc u)/2; the backward wave carries the cochlear echo, peak 15.30 mPa. **(B)** Profile of the locked session reconstruction along the duct (sign height over its threshold; gray, places outside its reach), with the estimated locus at 9.27 mm; the true front lies at 8.76 mm. **(C)** The OpenEar DELTA labyrinth (coarse build) as a point cloud of its scala tympani, scala vestibuli, vestibule and canals, the partition colored by the true loss; the estimated locus at s = 9.27 mm lies at (x, y, z) = (21.88, 20.27, 43.91) mm in the volume’s right-anterior-superior frame. The cube gives the right-left, anterior-posterior and head-foot axes of the dataset’s frame under this projection, as a CT viewer shows them. **(D)** Working outer hair cells per millimeter from the truth (black, 400 per mm when intact; inner hair cells 100 per mm) against the reconstructed census (blue, band over the reconstruction’s range): 3560 working outer hair cells between 11 and 20 mm in the truth, 3471 reconstructed. **(E)** The objective audiogram measured by CWT (blue, the forward audiogram model applied to the reconstructed map, DELTA coarse model ear, band over the map’s ranges) against the pure-tone audiogram (PTA; black, the shift of its mechanics at the eight audiometric frequencies). In a virtual ear the PTA is the forward model’s own threshold of the true map, the level at which its BEZ2018 nerve model gains 20 spikes per second; median absolute difference at 1 to 4 kHz 2.3 dB, largest true shift 46.6 dB. **(F)** The middle-ear readout at the probe: energy absorbance 1 − |R|² of the three 55 dB chirps (returned over incoming wave), with the CWT Reader Engine’s lumped eardrum fitted to it (travel time, resistance, mass, stiffness): canal 26.8 mm, resonance 2425 Hz. **(G)** The intracranial-pressure readout: the phase of the returned wave at the eardrum (canal round trip of the fit removed) over 250 Hz to 2 kHz, the quantity the annular ligament’s stiffness moves; this acquisition has no reference state, so no change is estimated.

**Fig. S7.**
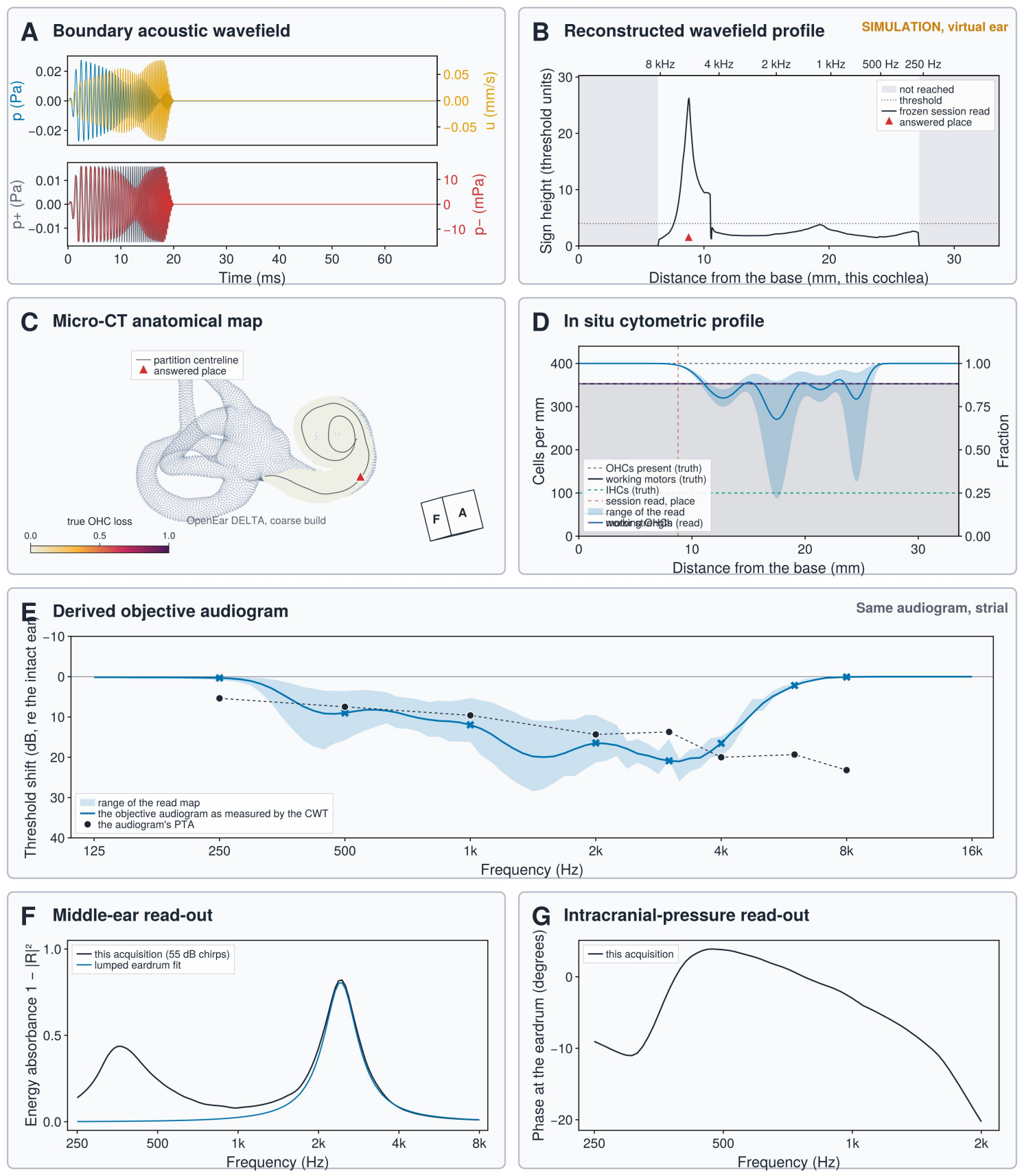
The strial ear of a matched pair with the same audiogram. Same audiogram, different physiology, the strial ear: the strial factor 0.88 along the whole duct set for the same 20 dB shift at 4 kHz. Panels **(A)** through **(G)** follow the conventions described in fig. S6. **(A)** The backward wave carries the cochlear echo, peak 15.30 mPa. **(B)** Profile of the locked session reconstruction along the duct (sign height over its threshold; gray, places outside its reach), with the estimated locus at 8.78 mm; the ear carries no focal lesion. **(C)** The estimated locus at s = 8.78 mm lies at (x, y, z) = (21.57, 20.23, 43.52) mm in the volume’s right-anterior-superior frame. **(D)** 3177 working outer hair cells between 11 and 20 mm in the truth (black, cells times motor strength), 2927 reconstructed. Motor strength 0.882 (purple dashed). **(E)** Median absolute difference at 1 to 4 kHz 2.9 dB, largest true shift 23.2 dB. **(F)** The middle-ear readout at the probe: energy absorbance 1 − |R|² of the three 55 dB chirps (returned over incoming wave), with the CWT Reader Engine’s lumped eardrum fitted to it (travel time, resistance, mass, stiffness): canal 25.0 mm, resonance 2421 Hz. **(G)** The intracranial-pressure readout: the phase of the returned wave at the eardrum (canal round trip of the fit removed) over 250 Hz to 2 kHz, the quantity the annular ligament’s stiffness moves; this acquisition has no reference state, so no change is estimated.

**Fig. S8.**
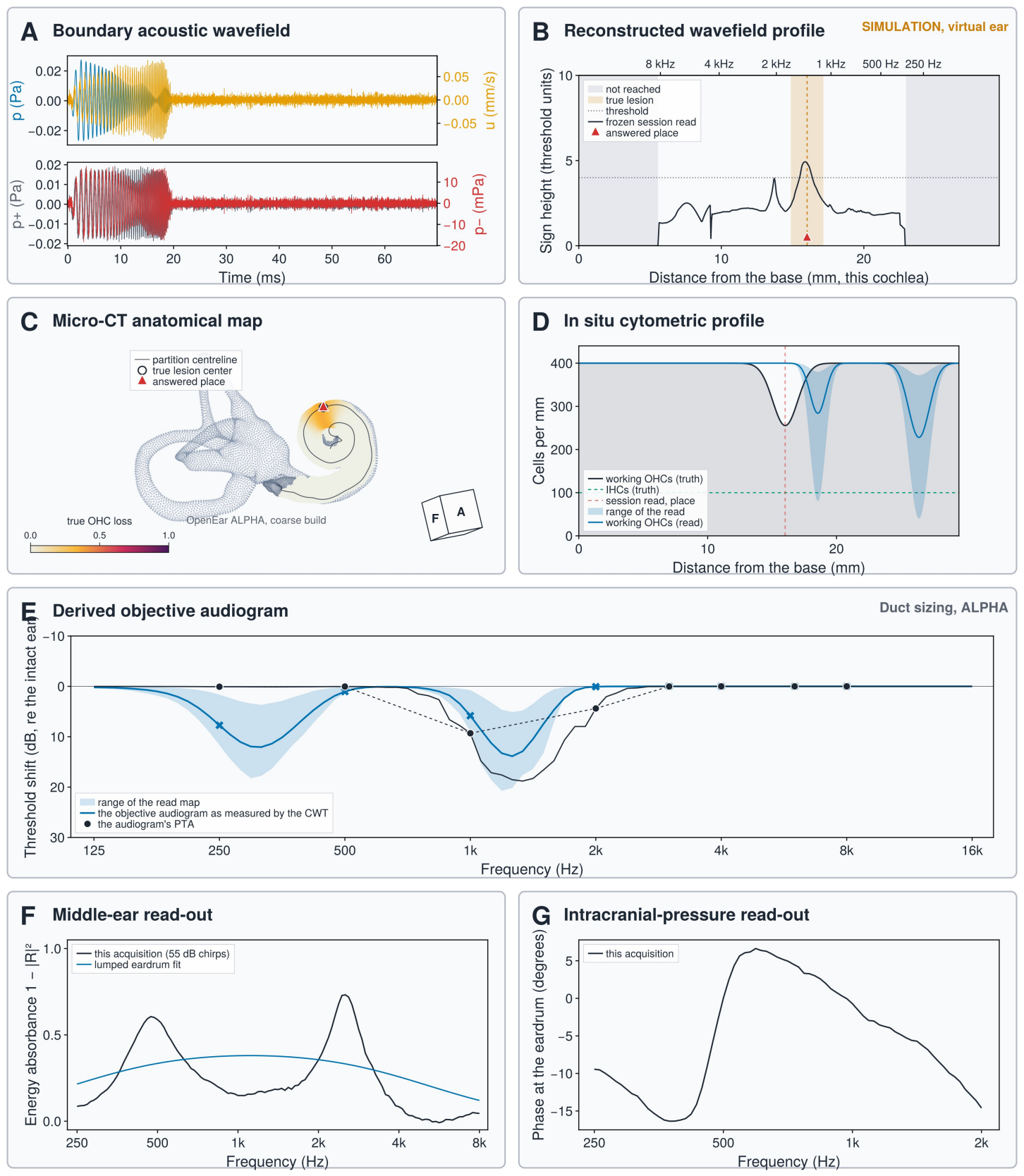
Localization on the shortest duct. Patient-specific duct sizing: a lesion on the OpenEar ALPHA cochlea, whose basilar membrane is 29.50 mm long, localized by a reconstruction that operates on a 33.75 mm frame. Panels **(A)** through **(G)** follow the conventions described in fig. S6. **(A)** The backward wave carries the cochlear echo, peak 18.29 mPa. **(B)** Profile of the locked session reconstruction along the duct (sign height over its threshold; gray, places outside its reach), with the estimated locus at 16.01 mm; the true lesion lies at 16.02 mm (half-width 1.14 mm, 36% loss). **(C)** The OpenEar ALPHA labyrinth (coarse build); the estimated locus at s = 16.01 mm lies at (x, y, z) = (28.68, 18.34, 36.71) mm in the volume’s right-anterior-superior frame. **(D)** 3249 working outer hair cells between 11 and 20 mm in the truth, 3426 reconstructed. Compression slope of the gated echo against level at the probe floor -0.011 dB/dB. **(E)** PTA (black, its own build and roughness); median absolute difference at 1 to 4 kHz 1.8 dB, largest true shift 9.3 dB. **(F)** The middle-ear readout at the probe: energy absorbance 1 − |R|² of the three 55 dB chirps (returned over incoming wave), with the CWT Reader Engine’s lumped eardrum fitted to it (travel time, resistance, mass, stiffness): canal 26.9 mm, resonance 1110 Hz. **(G)** The intracranial-pressure readout: the phase of the returned wave at the eardrum (canal round trip of the fit removed) over 250 Hz to 2 kHz, the quantity the annular ligament’s stiffness moves; this acquisition has no reference state, so no change is estimated.

**Fig. S9.**
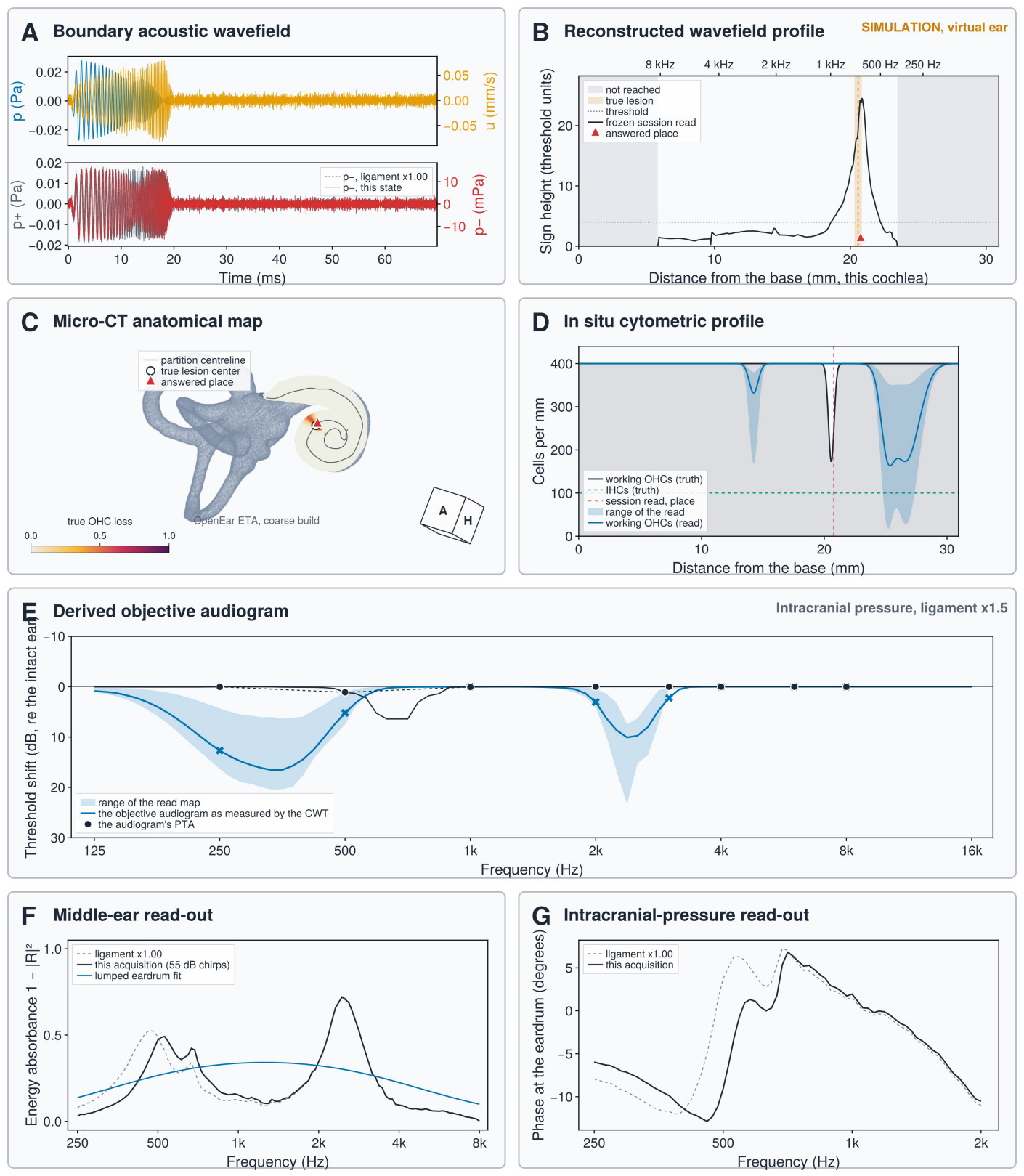
Intracranial pressure reaching the stapes. Intracranial pressure reaching the stapes: the ETA ear recorded with its annular ligament 1.5 times stiffer. Panels **(A)** through **(G)** follow the conventions described in fig. S6. **(A)** The backward wave carries the cochlear echo, peak 17.11 mPa. **(B)** Profile of the locked session reconstruction along the duct (sign height over its threshold; gray, places outside its reach), with the estimated locus at 20.76 mm; the true lesion lies at 20.57 mm (half-width 0.27 mm, 57% loss). **(C)** The OpenEar ETA labyrinth (coarse build); the estimated locus at s = 20.76 mm lies at (x, y, z) = (21.85, 18.04, 40.78) mm in the volume’s right-anterior-superior frame. **(D)** 3599 working outer hair cells between 11 and 20 mm in the truth, 3538 reconstructed. Compression slope of the gated echo against level at the probe floor 0.085 dB/dB, 0.092 in the reference state. **(E)** PTA (black, its own build and roughness); median absolute difference at 1 to 4 kHz 1.1 dB, largest true shift 1.1 dB. **(F)** The middle-ear readout at the probe: energy absorbance 1 − |R|² of the three 55 dB chirps (returned over incoming wave), with the CWT Reader Engine’s lumped eardrum fitted to it (travel time, resistance, mass, stiffness): canal 23.3 mm, resonance 1258 Hz; dashed, the same ear at ligament x1.00. **(G)** The intracranial-pressure readout: the phase of the returned wave at the eardrum (canal round trip of the fit removed) over 250 Hz to 2 kHz, the quantity the annular ligament’s stiffness moves, against the same ear at ligament x1.00; mean change -1.37 degrees over 250 to 1000 Hz and 0.36 degrees over 1 to 2 kHz.

**Fig. S10.**
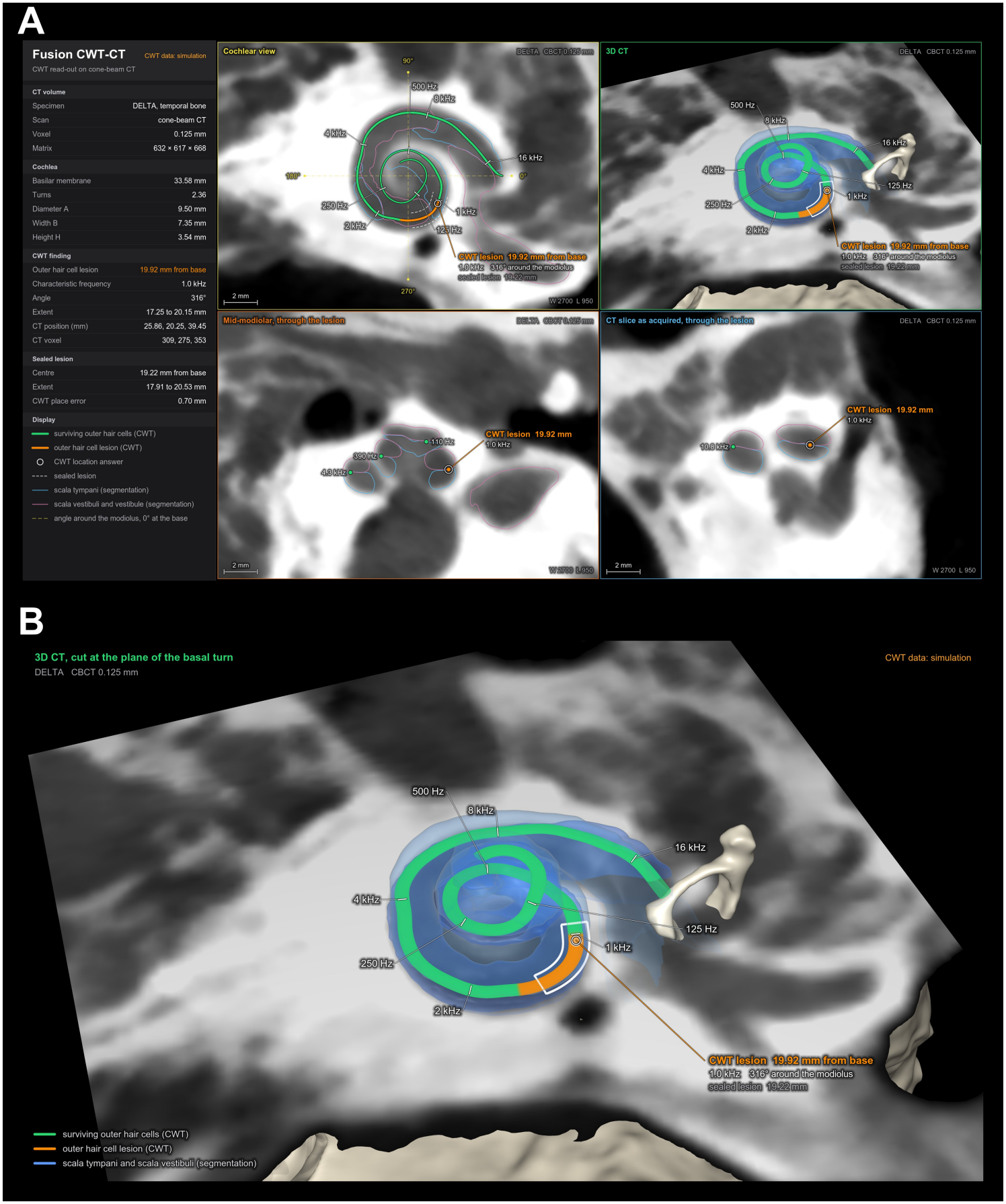
Fusion CWT-CT of a virtual ear on the cone-beam CT of a human temporal bone. **(A)** Cone-beam CT of temporal bone DELTA (OpenEar, 0.125 mm voxels, 632 × 617 × 668) carrying the CWT readout of one virtual ear of the main trial (DELTA surface build, basilar membrane 33.58 mm, 2.36 turns). Top, the cochlear view in the plane of the basal turn and the CT rendered in 3D with the CWT partition; bottom, the mid-modiolar plane through the lesion and the CT slice as acquired through the lesion. Green, surviving outer hair cells; orange, outer hair cell lesion answered by the severity readout (17.25 to 20.15 mm from the base); white circle, location answer of the locked CWT Reader Engine in session mode, 19.92 mm from the base (characteristic frequency 1.0 kHz, 316° around the modiolus, CT voxel 309, 275, 353); white dashed outline, sealed lesion, 19.22 mm (half-width 1.31 mm), place error 0.70 mm. Blue and pink contours, scala tympani and scala vestibuli of the OpenEar segmentation, coregistered with the CT. Frequencies follow the Greenwood map scaled to the ear’s basilar-membrane length; diameter A, width B and height H are measured on the segmentation. **(B)** The cochlear view in 3D: the CT volume cut at the plane of the basal turn and rendered as bone surface, with the stapes, the scala tympani and scala vestibuli and the CWT partition. Scale bars, 2 mm.

**Fig. S11.**
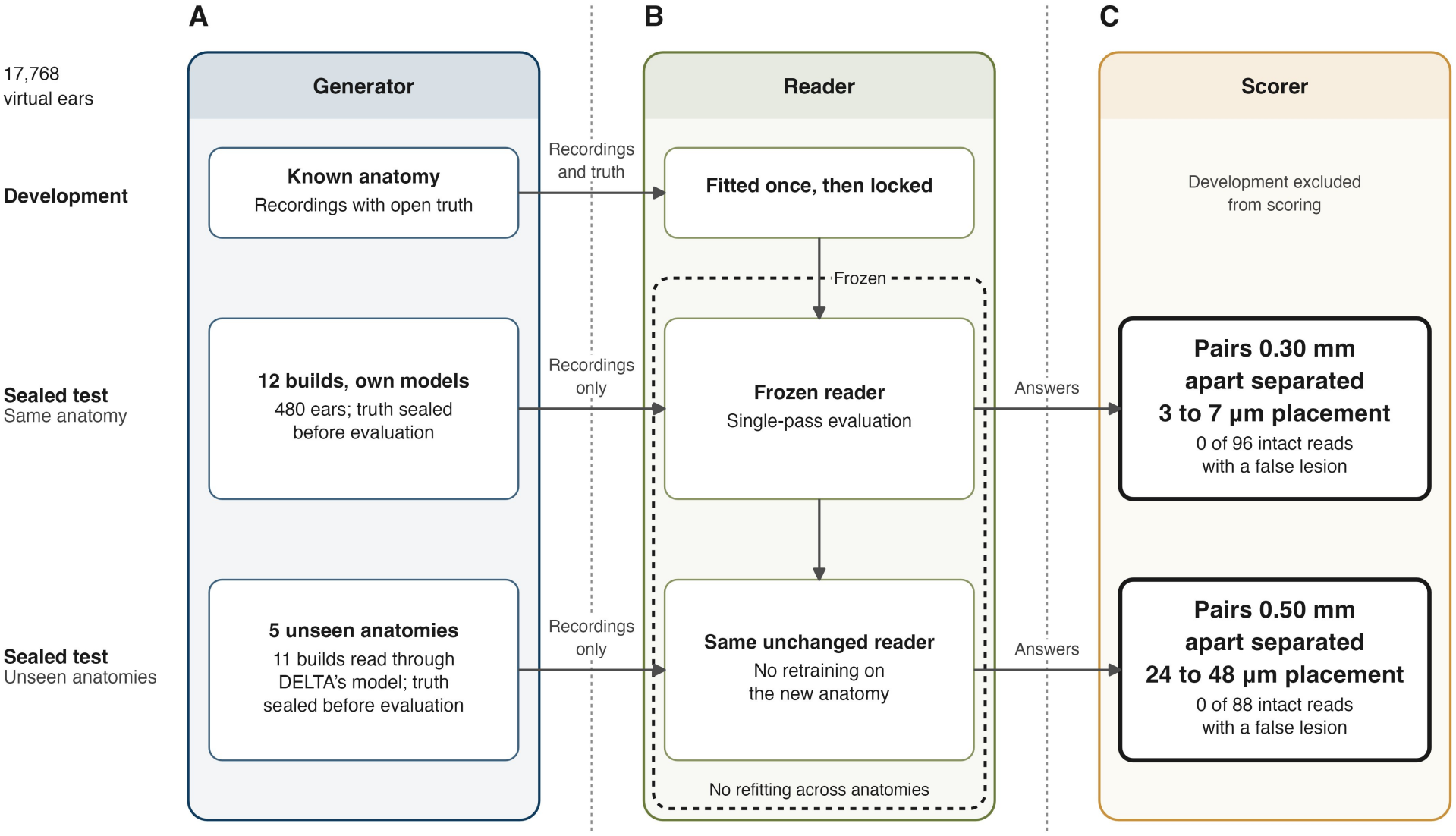
Design of the virtual clinical trial. **(A)** The CWT Human Auditory Apparatus Digital Twin Engine (CWT-Auris) generated the virtual recordings of the development, pilot, sensitivity and benchmark cohorts (17,768 virtual ears), with the sealed benchmarks on six OpenEar human temporal-bone anatomies, each in two builds, and cryptographically secured the ground-truth parameter sets with SHA-256 manifests before any reconstruction; it is verified against an independent full-3D model to 1.8 × 10^−11^. Partition geometry and coordinate frame were verified on 24 further human temporal bones, a synchrotron-imaged cochlea (H02) and 23 bony labyrinths with paired clinical CT and micro-CT. **(B)** The back-projection and session solvers of the CWT Reader Engine share no code and no matrices with it, and the exact-scattering solver reads through its linearized partition operators, behind the Anti-Inverse Crime Firewall. It was fitted once on development banks of one anatomy, DELTA, with open truth, locked, and reconstructed the sealed bank in one blinded evaluation (9,572 reads): each of the 12 builds with its own model, and the eleven other builds, including the five unseen anatomies, through DELTA’s model without retraining. **(C)** Blinded scoring verified the seal and scored the CWT Reader Engine once; development banks were not part of the blinded scoring. On the sealed bank of 480 ears, the exact-scattering reconstruction separated middle-turn lesions 0.30 mm apart and placed single lesions to a median 3 to 7 µm with each build’s own model, with no false lesion in 96 intact-ear reads, and separated lesions 0.50 mm apart in all six readable cross-anatomical cases (6 of 12 ears overall) and placed them to 24 to 48 µm through DELTA’s model, with no false lesion in 88 intact-ear reads. The study was designed against the recommendations of FDA VICTRE, the FDA 2023 credibility guidance, ASME V&V 40 and Good Simulation Practice, and reported to STARD.

**Fig. S12.**
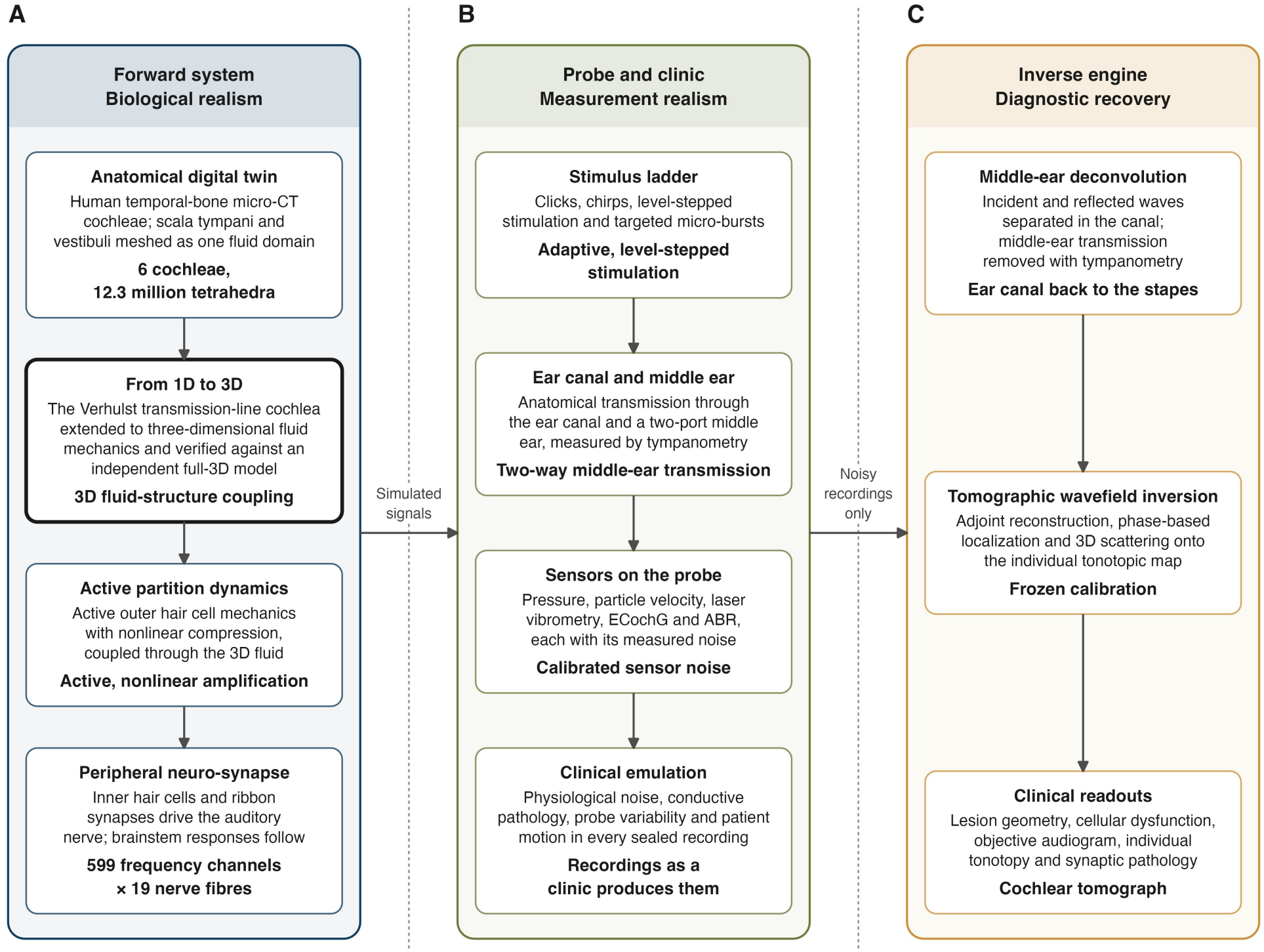
Experiment architecture of Cochlear Wavefield Tomography. **(A)** The CWT Human Auditory Apparatus Digital Twin Engine (CWT-Auris), an end-to-end, anatomically authentic digital twin of the complete human auditory apparatus (time domain, Dormand-Prince at 100 kHz), builds six human temporal-bone digital twins from OpenEar cone-beam CT and optical micro-slicing, lifts the transmission-line cochlea of Verhulst et al. into three-dimensional potential-flow fluid coupling with Stokes dissipation (verified against an independent full-3D model to 1.8 × 10^−11^), drives the active partition with Zweig delayed stiffness at 400 outer hair cells per millimeter, and ends in the Altoè-Verhulst inner hair cell and the BEZ2018 ribbon synapse; the 1D to 3D step is outlined. **(B)** What reaches and leaves the ear: the stimulus ladder, the ear canal and tympano-ossicular two-port, the probe sensors with their measured noise, and the clinical disturbances injected into every sealed recording. **(C)** The inverse engine (back-projection and session solvers in Julia that share no code or matrices with the forward engine, and an exact-scattering solver that reads through its linearized partition operators; locked before each read) receives noisy recordings only, deconvolves the middle ear to stapes boundary conditions, back-projects the wavefield onto the personalized tonotopic map and the anatomy, and returns the clinical readouts.

**Fig. S13.**
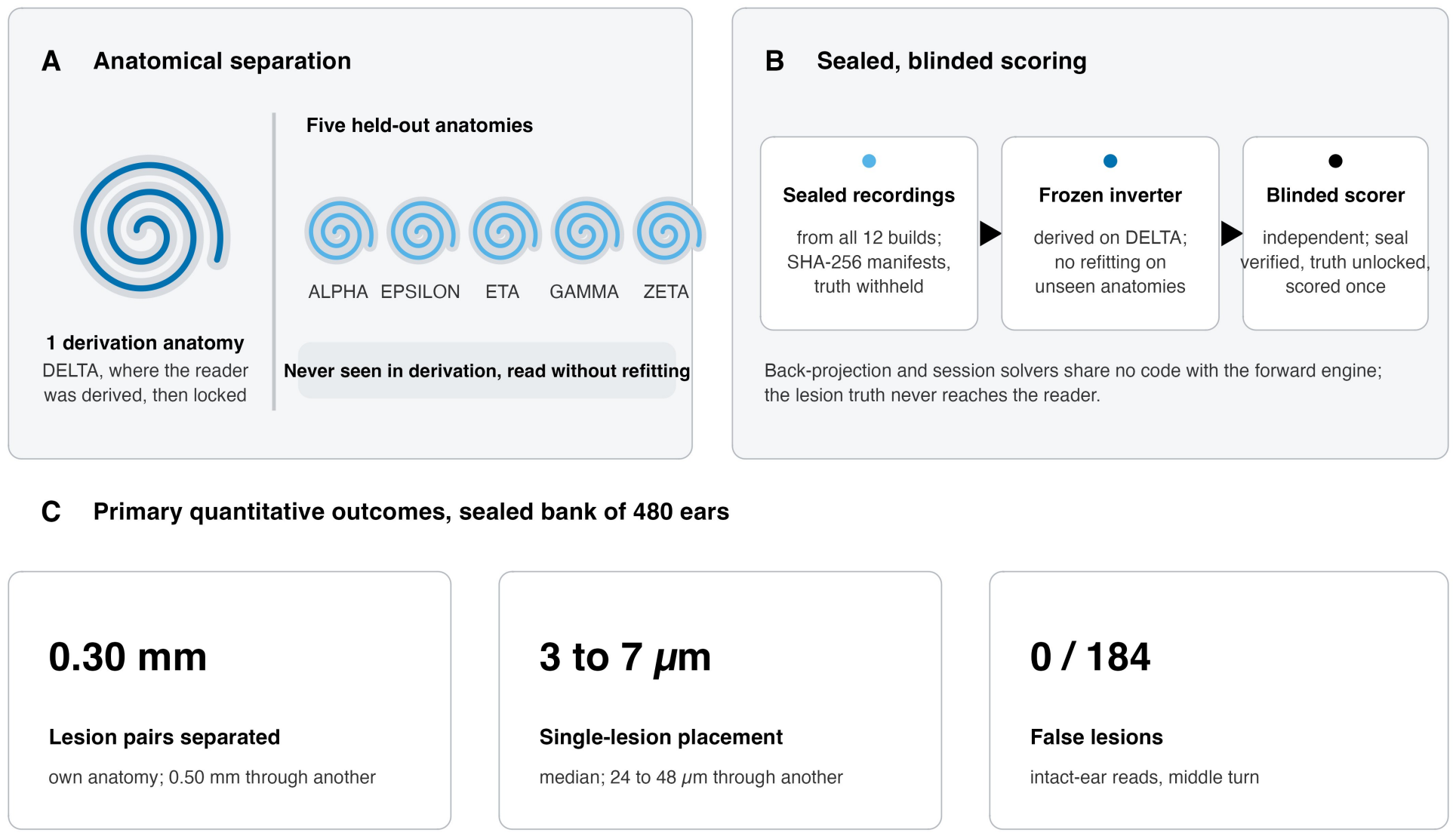
Independent evaluation of Cochlear Wavefield Tomography, schematic. **(A)** Anatomical separation: the CWT Reader Engine was derived and locked on one human temporal-bone anatomy (DELTA, blue) and applied without refitting to five previously unencountered anatomies (ALPHA, EPSILON, ETA, GAMMA, ZETA, light blue); the spirals are schematic. **(B)** Sealed, blinded scoring; the dot marks where each step comes from: recordings from all 12 builds sealed with SHA-256 manifests and their truth withheld; the reconstruction derived on DELTA and locked; blinded scoring that verifies the seal, unlocks the truth and scores once. The back-projection and session solvers share no code and no matrices with CWT-Auris; the exact-scattering solver reads through its linearized partition operators. **(C)** Primary outcomes on the sealed bank of 480 ears: lesion pairs 0.30 mm apart separated in the middle turn with each build’s own model (0.50 mm through DELTA’s model in all six readable cross-anatomical cases, 6 of 12 ears overall), single lesions placed to a median 3 to 7 µm (24 to 48 µm through DELTA’s model), and no false lesion in 184 intact-ear reads of the middle turn.

**Fig. S14.**
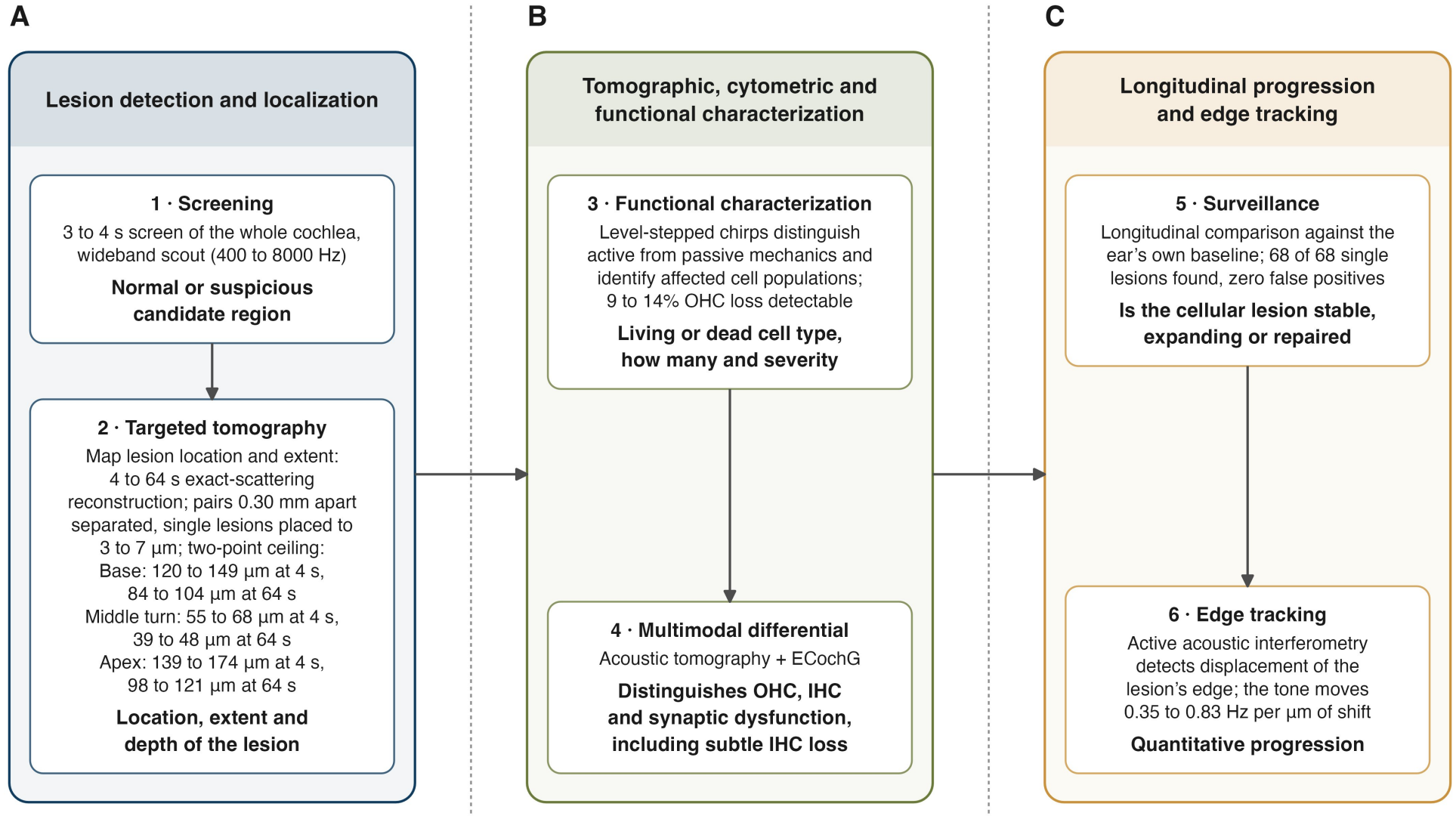
Staged diagnostic pathway of Cochlear Wavefield Tomography. Six stages. **(A)** Lesion detection and localization. An adaptive screen (wideband scout, then aimed micro-bursts) found 20 of 21 lesions with 0 false detections; a candidate region goes to an exact-scattering reconstruction at 25 dB SPL. On the sealed bank it separated lesions 0.30 mm apart and placed single lesions to a median 3 to 7 µm in the middle turn; its two-point ceiling, computed at 35 dB SPL, is 55 to 68 µm in the middle turn at 4 s (39 to 48 µm at 64 s), 120 to 149 µm at the base and 139 to 174 µm at the apex; a region the reconstruction cannot split is reported as one unresolved lesion complex. **(B)** Tomographic, cytometric and functional characterization. Chirps at 35, 45, 55 and 65 dB SPL separate active from passive mechanics (echo growth at most 0.190 against 1.000 dB/dB, 0 of 240 active and linear ears overlapping) and count outer hair cells to within 9 to 14 percent; electrocochleography separates outer hair cell, inner hair cell (to 4 percent) and synaptic loss. **(C)** Longitudinal progression and edge tracking. Against its own baseline, the exact-scattering reconstruction found 68 of 68 single middle-turn lesions with no false detection in 96 intact-ear reads; where a sharp lesion rings, its limit-cycle tone moves 0.75 to 0.83 Hz per µm of edge shift at 9 mm and 0.35 to 0.37 Hz per µm at 15 mm with the ear held, and is read to 1 to 4 nm in 4 s under probe noise, for a lesion of unchanged width and depth.

**Fig. S15.**
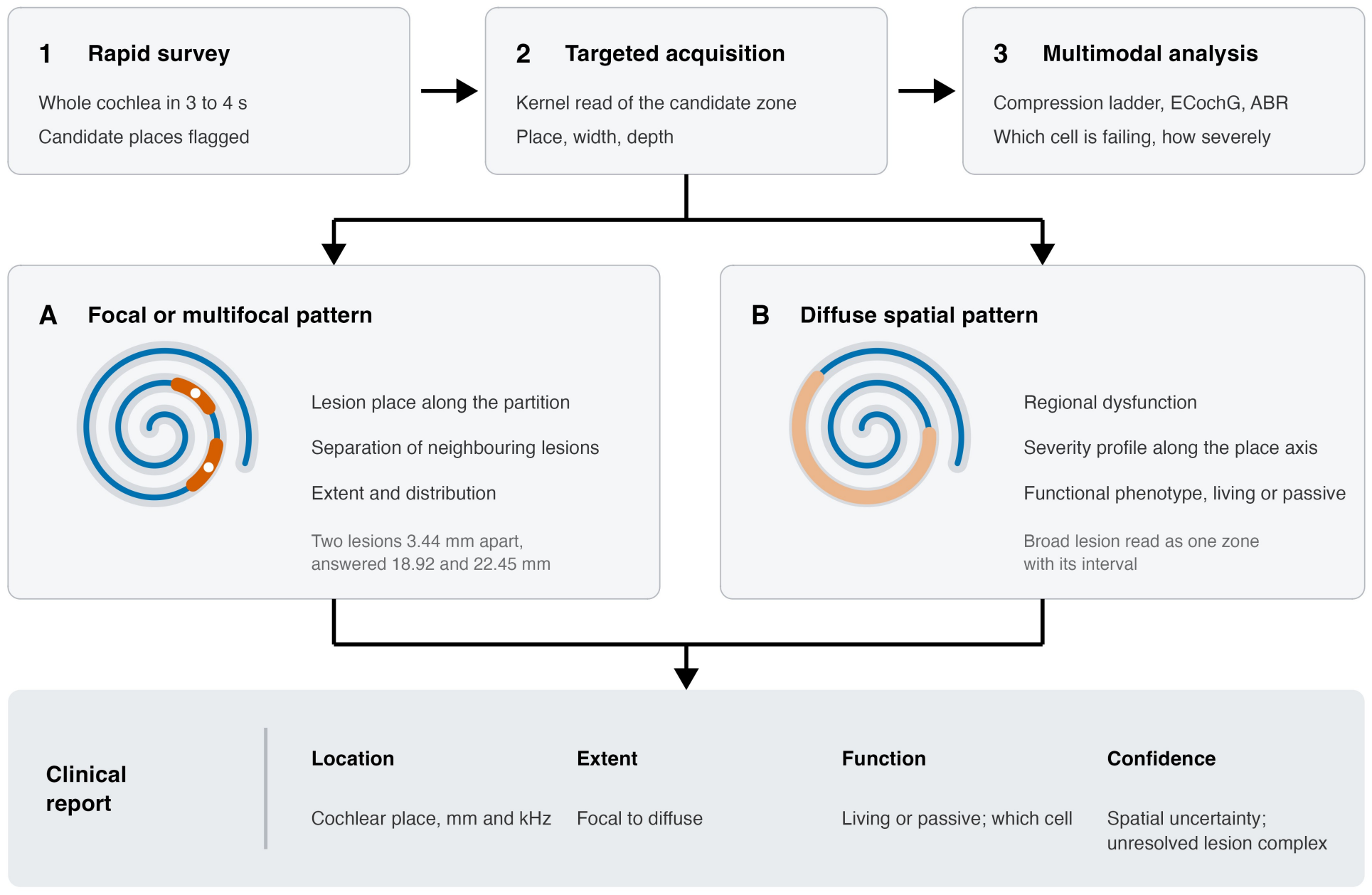
Clinical interpretation, from screening to spatial diagnosis. A rapid survey of the whole cochlea (3 to 4 s) flags candidate places; a targeted exact-scattering reconstruction of the candidate zone gives place, width and depth; the compression ladder with electrocochleography and ABR differentiates the cellular pathology and quantifies the severity of impairment. The spatial pattern of the targeted reconstruction branches the interpretation: focal or multifocal (lesion place, separation of neighboring lesions, extent; the vermilion segments are two lesions 3.44 mm apart localized at 18.92 and 22.45 mm) or diffuse (regional dysfunction, severity profile, functional phenotype; the lighter segment is a broad zone estimated with its interval). The clinical report carries location, extent, function and confidence, including any unresolved lesion complex. Spirals are schematic.

**Table S1.**
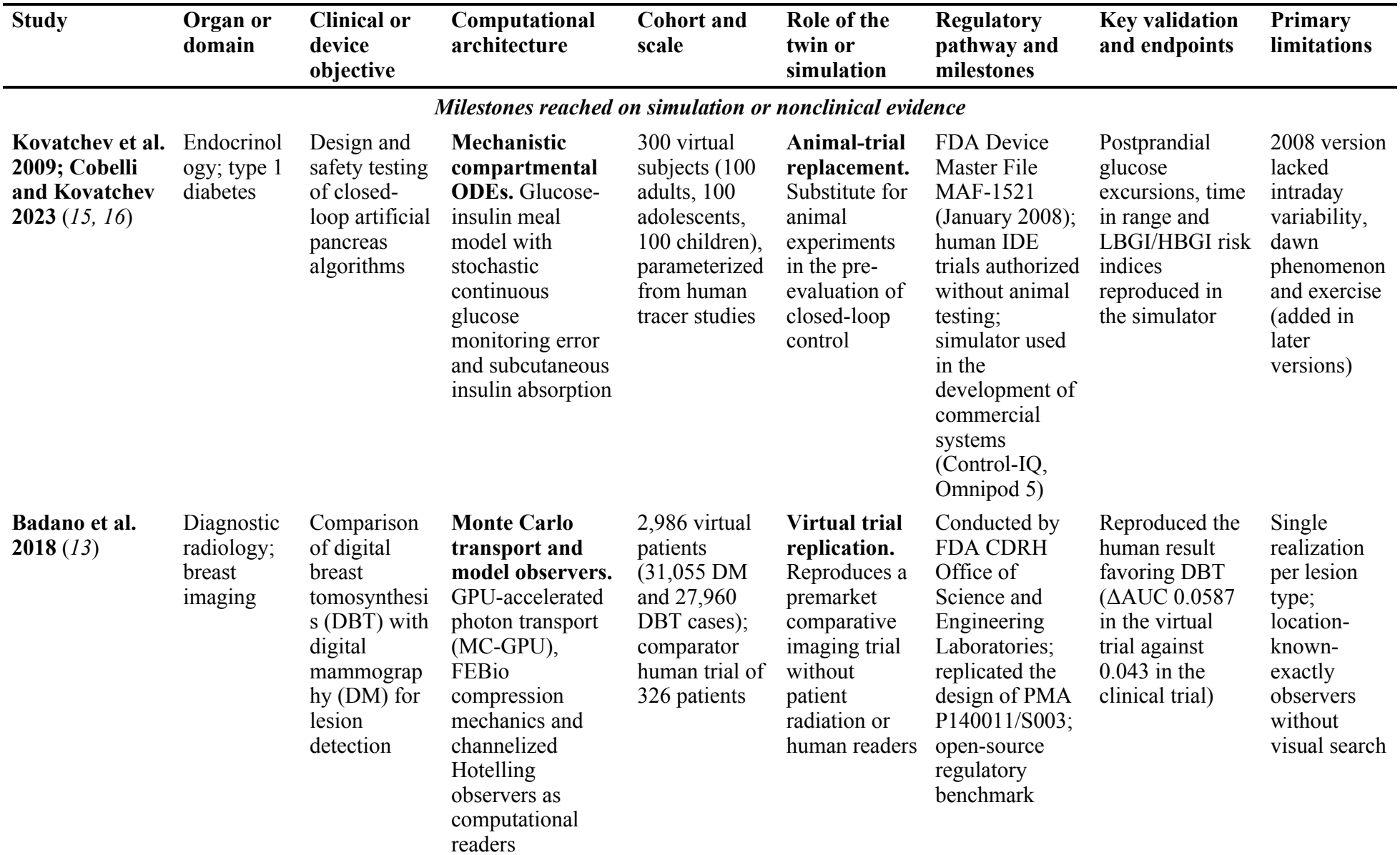
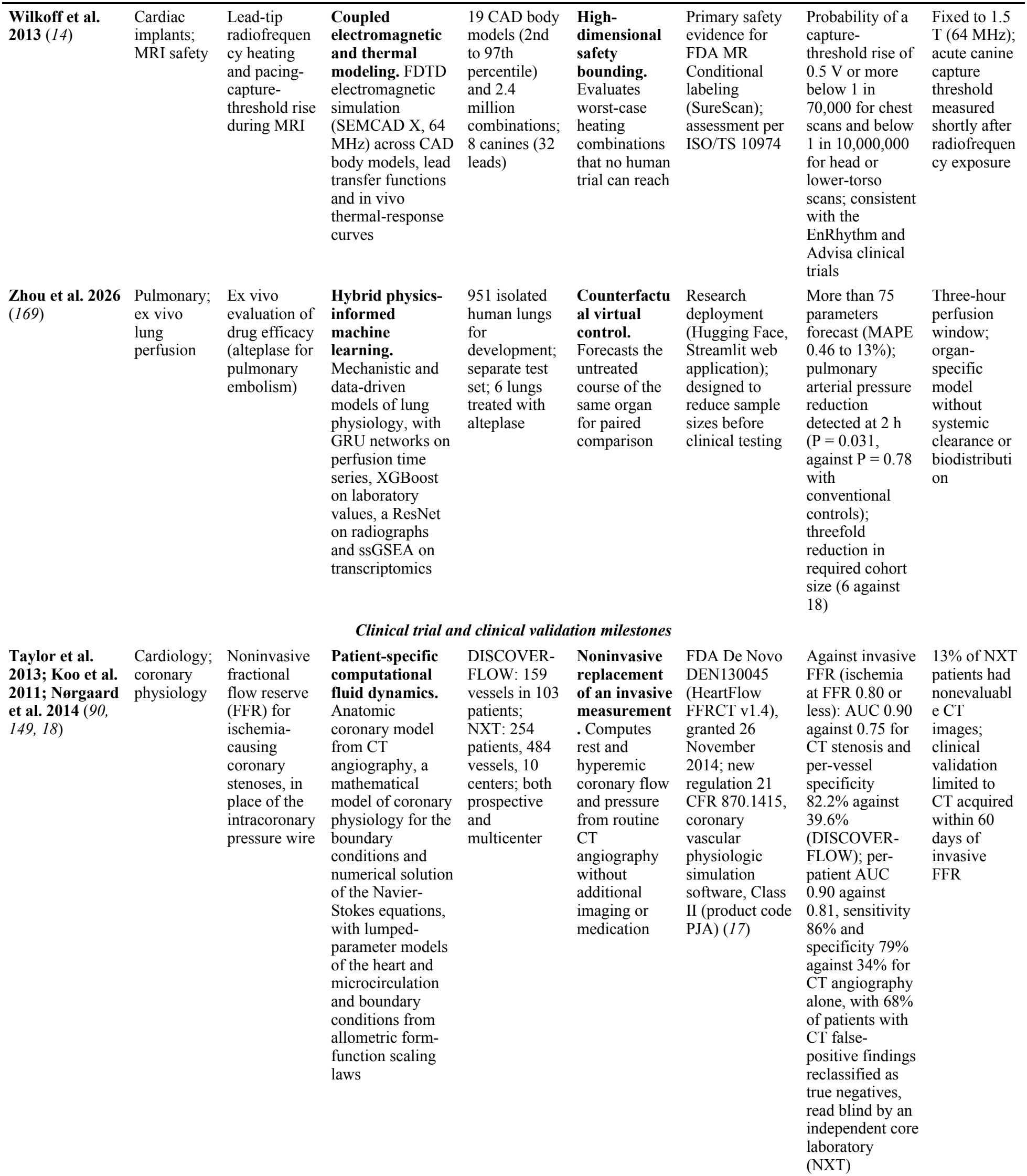
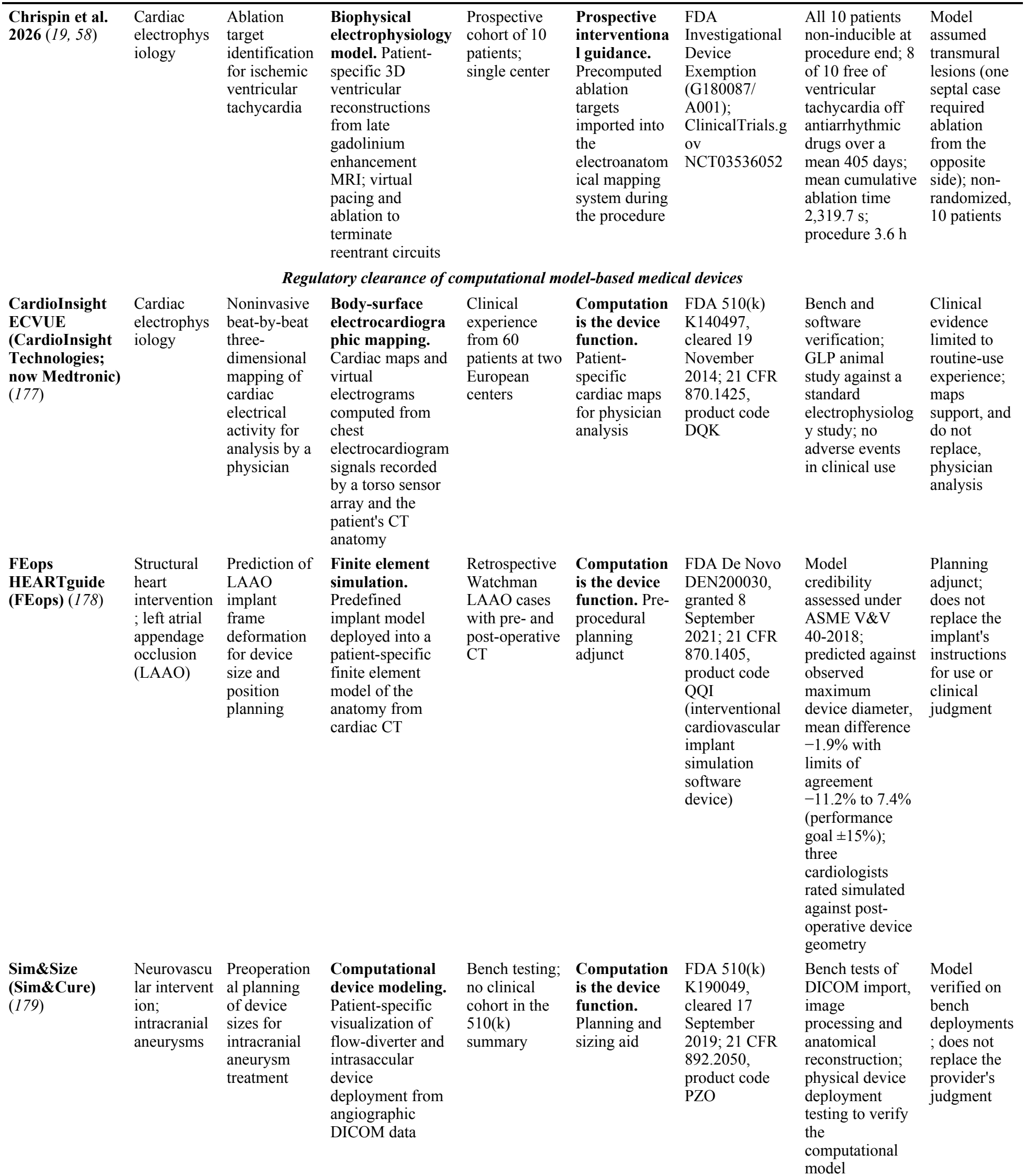
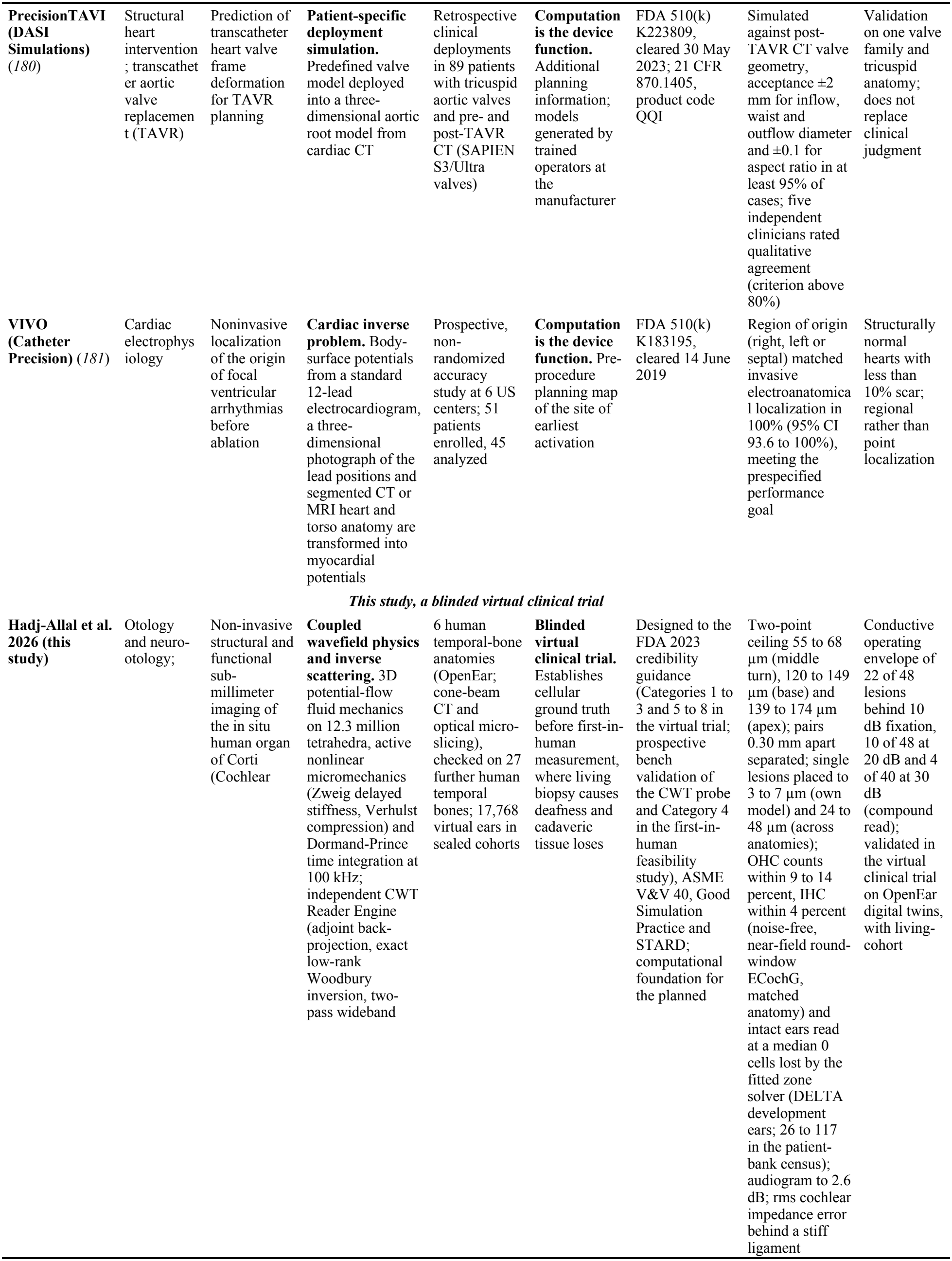
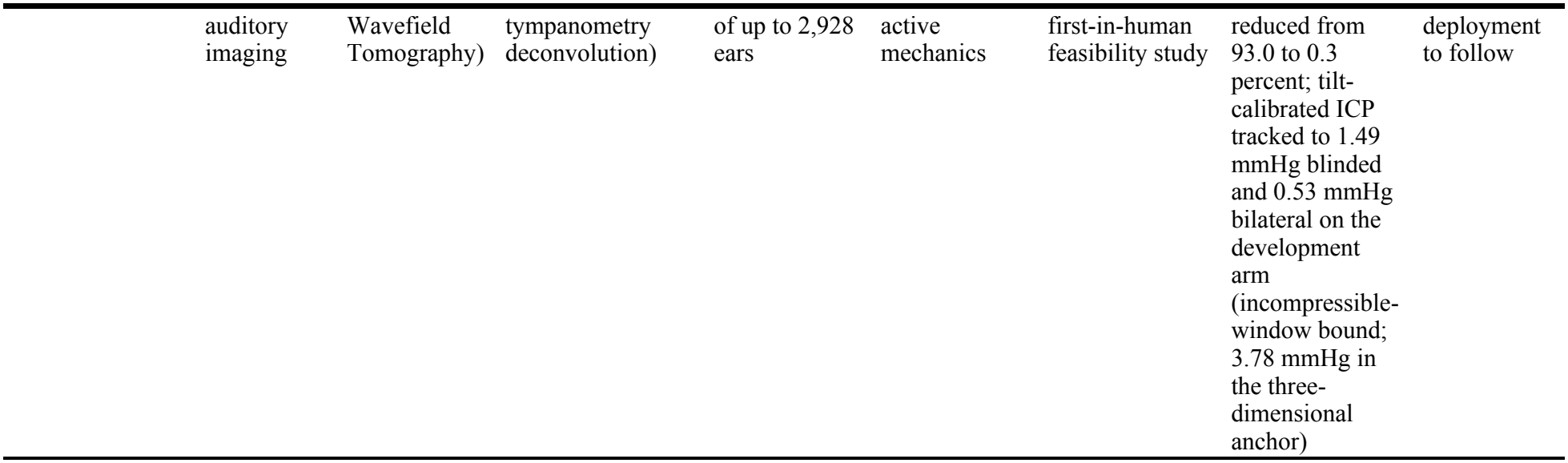
Comparative architecture, validation benchmarks, and regulatory milestones of medical digital twins and in silico clinical trials. Landmark virtual clinical trials and medical digital twins with a regulatory or clinical outcome, compared with Cochlear Wavefield Tomography. Rows are grouped by evidence stage: milestones reached on simulation or nonclinical evidence alone, milestones reached in clinical trials or clinical validation studies, regulatory clearance of computational model-based medical devices, and this study, a blinded virtual clinical trial. In the cleared devices, the patient-specific computation is the device function; the evidence behind each clearance is listed by row. Abbreviations: AUC, area under the receiver operating characteristic curve; CAD, computer-aided design; CDRH, Center for Devices and Radiological Health; CGM, continuous glucose monitoring; CT, computed tomography; DICOM, Digital Imaging and Communications in Medicine; ECochG, electrocochleography; FDTD, finite-difference time domain; FFR, fractional flow reserve; GLP, Good Laboratory Practice; GPU, graphics processing unit; GRU, gated recurrent unit; ICP, intracranial pressure; IDE, Investigational Device Exemption; IHC, inner hair cell; LAAO, left atrial appendage occlusion; LBGI/HBGI, low and high blood glucose indices; MAPE, mean absolute percentage error; ODE, ordinary differential equation; OHC, outer hair cell; PMA, premarket approval; ssGSEA, single-sample gene set enrichment analysis; STARD, Standards for Reporting of Diagnostic Accuracy Studies; TAVR, transcatheter aortic valve replacement.

**Table S2.**
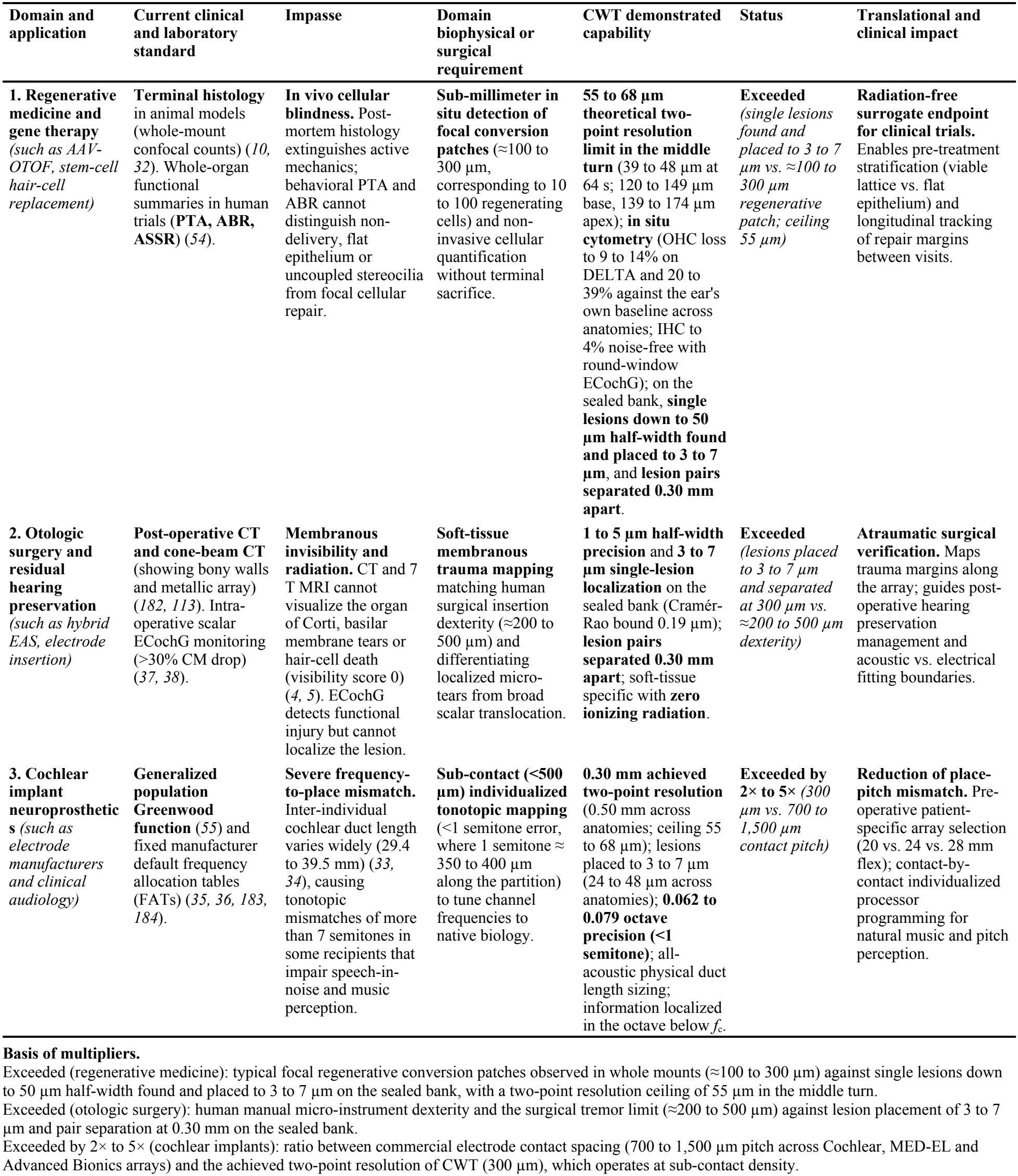
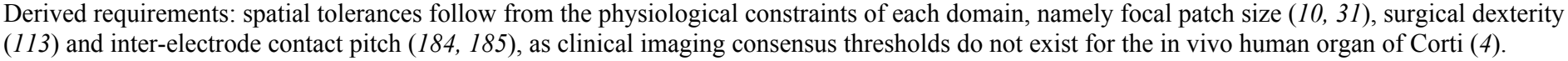
Resolution benchmarks and translational utility of Cochlear Wavefield Tomography across regenerative medicine, otologic surgery and cochlear implants. Comparison of current clinical standards, the underlying impasses, domain biophysical and surgical requirements, demonstrated CWT performance capabilities and CWT clinical impact for that domain. AAV, adeno-associated virus; ABR, auditory brainstem response; ASSR, auditory steady-state response; CM, cochlear microphonic; EAS, electric-acoustic stimulation; ECochG, electrocochleography; IHC, inner hair cell; OHC, outer hair cell; PTA, pure-tone audiometry.

**Table S3.**
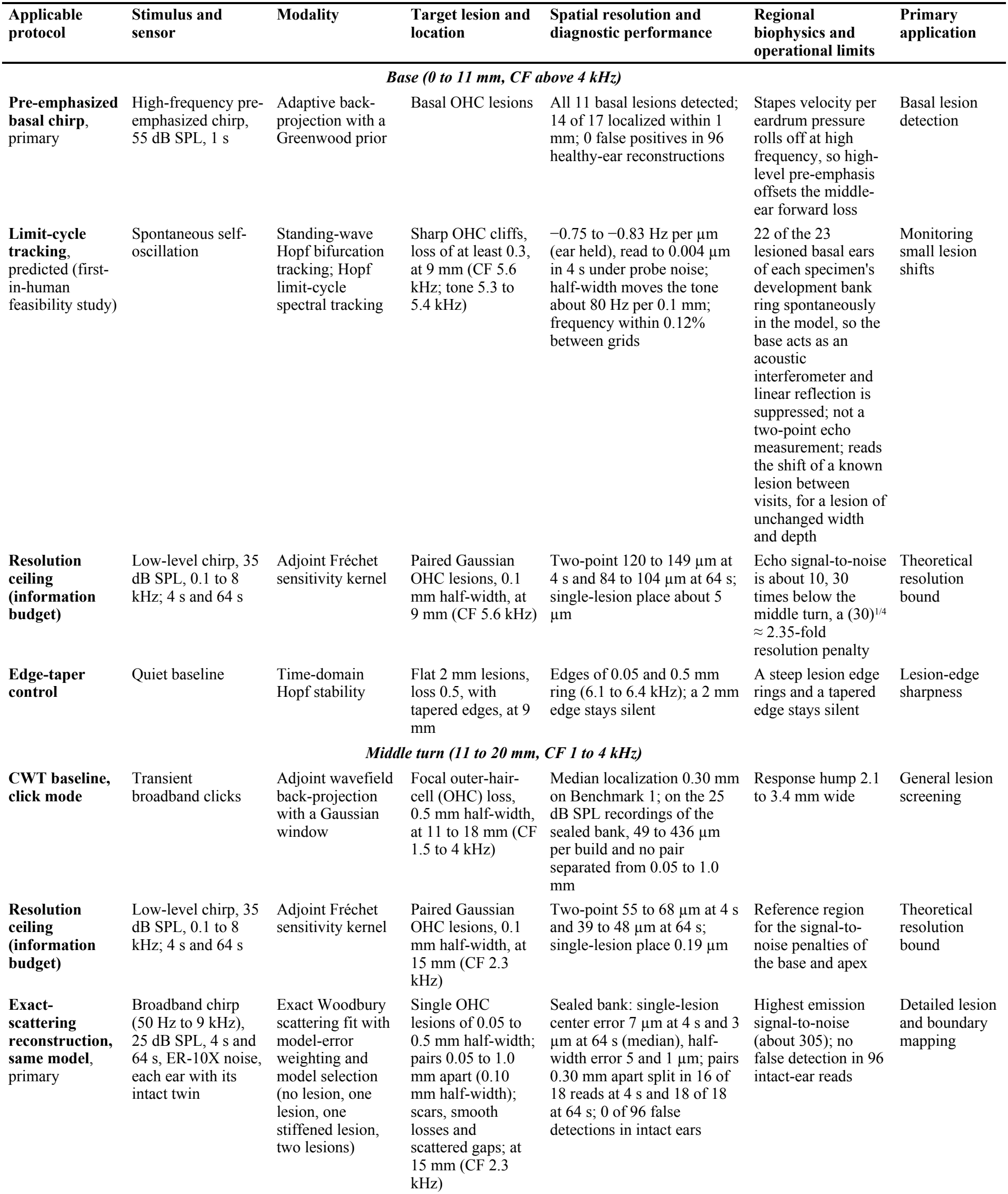
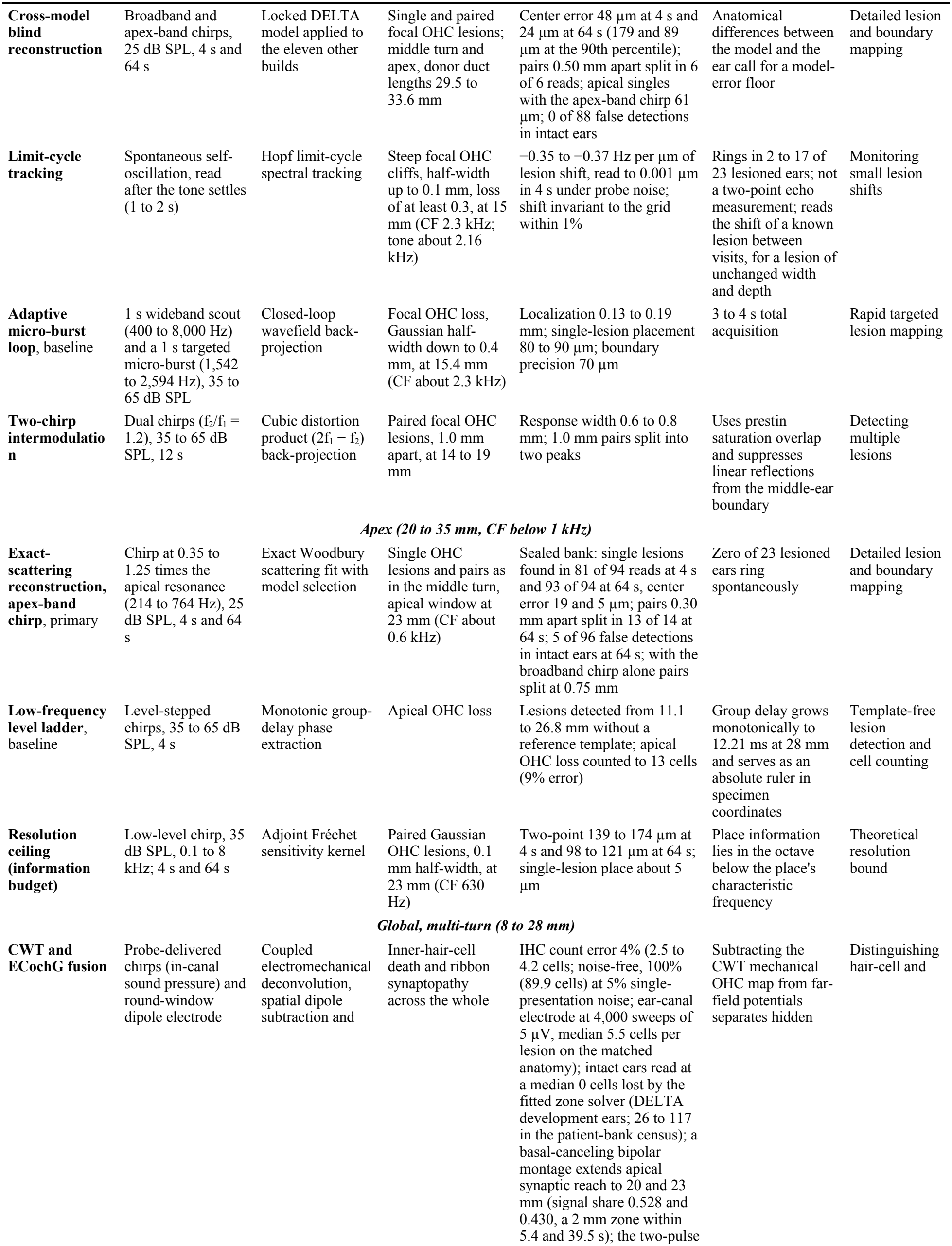
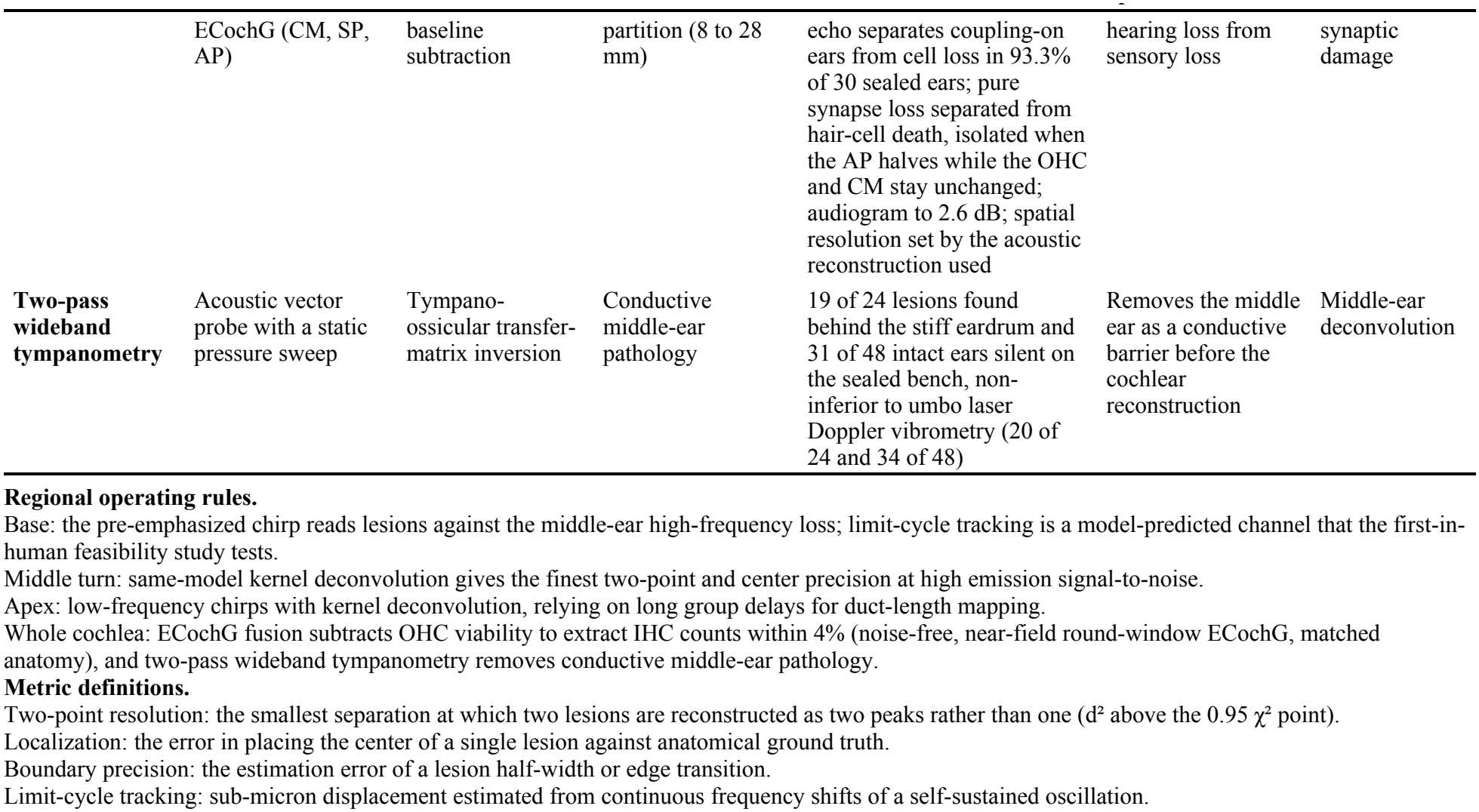
Cochlear partition location, applicable CWT protocols and their performance. Each cochlear region with the protocol that applies to it, its stimulus and sensor channels, modality, target lesion, resolution, the regional biophysics that governs it and its primary application, including the resolution-ceiling studies. AP, action potential; CF, characteristic frequency; CM, cochlear microphonic; ECochG, electrocochleography; IHC, inner hair cell; OHC, outer hair cell; SP, summating potential.

**Table S4.**
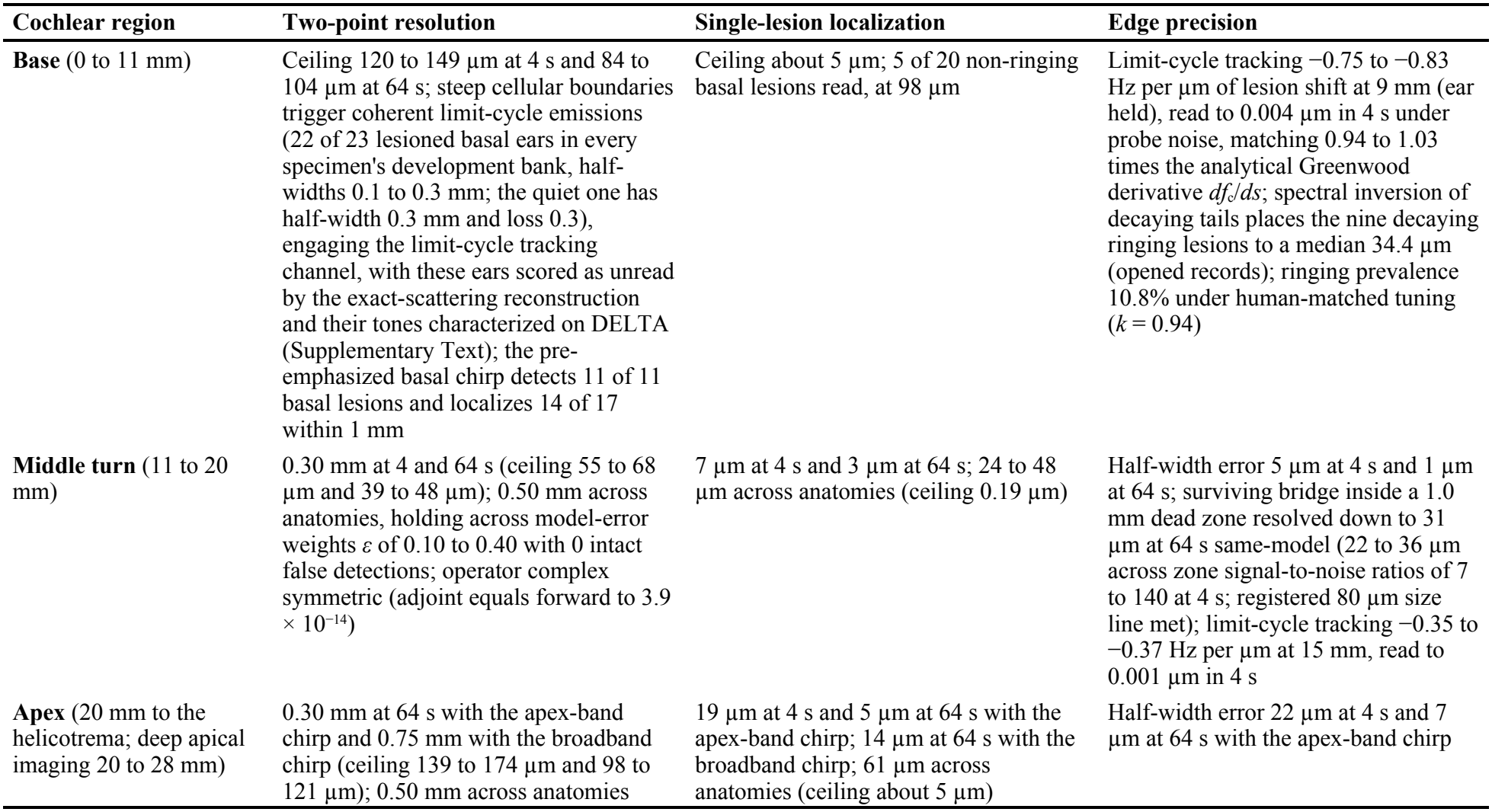
Spatial resolution of Cochlear Wavefield Tomography by cochlear region. Measured values come from the sealed bank of the exact-scattering reconstruction (480 ears on 12 builds of six donor cochleae, 25 dB SPL, answered once), with each build’s own model unless marked across anatomies; ceilings are the information limits at 35 dB SPL with the model known exactly. Two-point resolution is the smallest separation at which two lesions are reconstructed as two; single-lesion localization is the median error of a lesion center; edge precision is the median error of a lesion half-width.

**Table S5.**
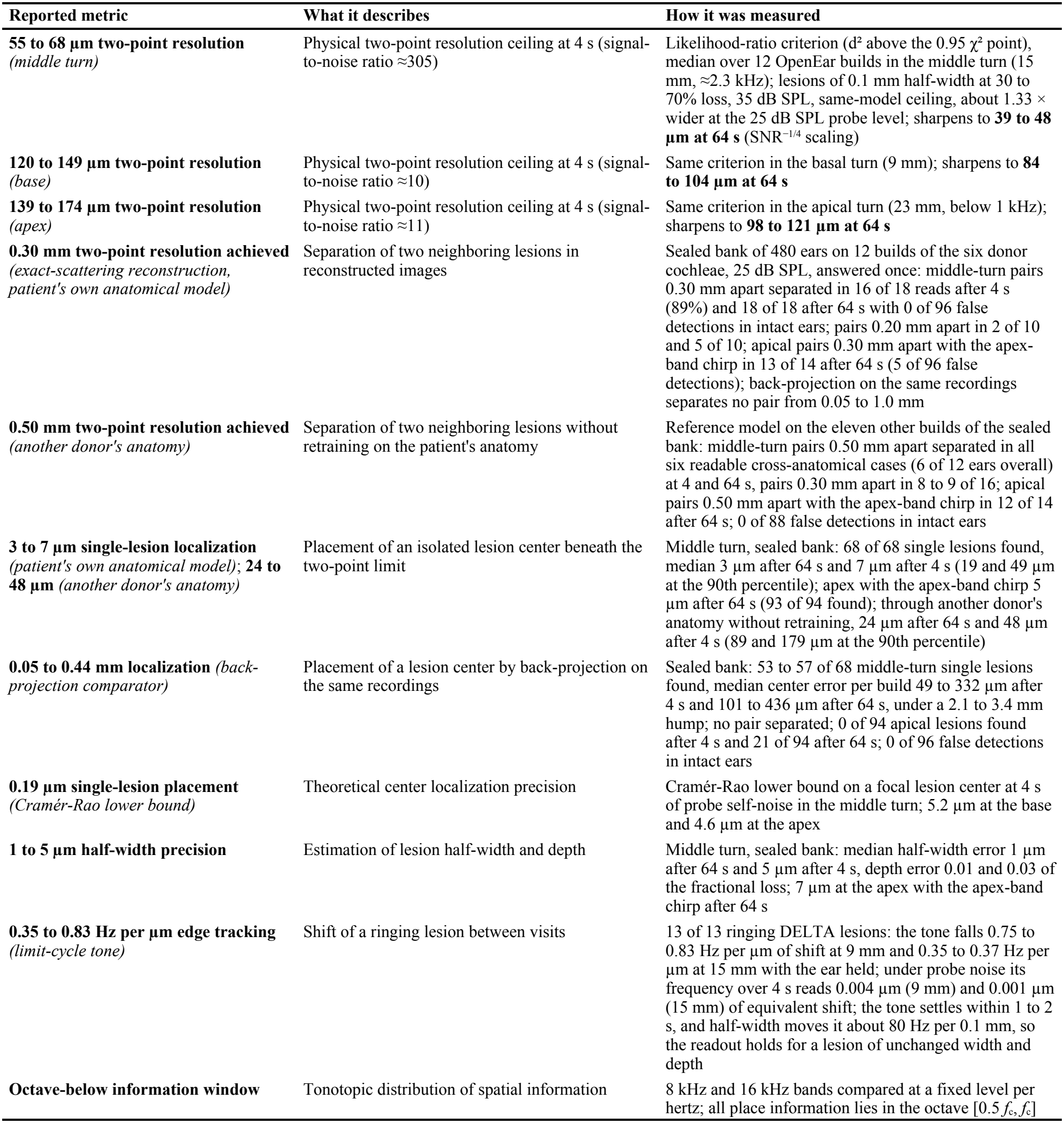
Spatial metrics of Cochlear Wavefield Tomography. Two-point resolution is the separation of neighboring features, localization is the placement of a lesion, and boundary precision is the estimation of a lesion edge under the tested conditions. SNR, signal-to-noise ratio.

**Table S6.**
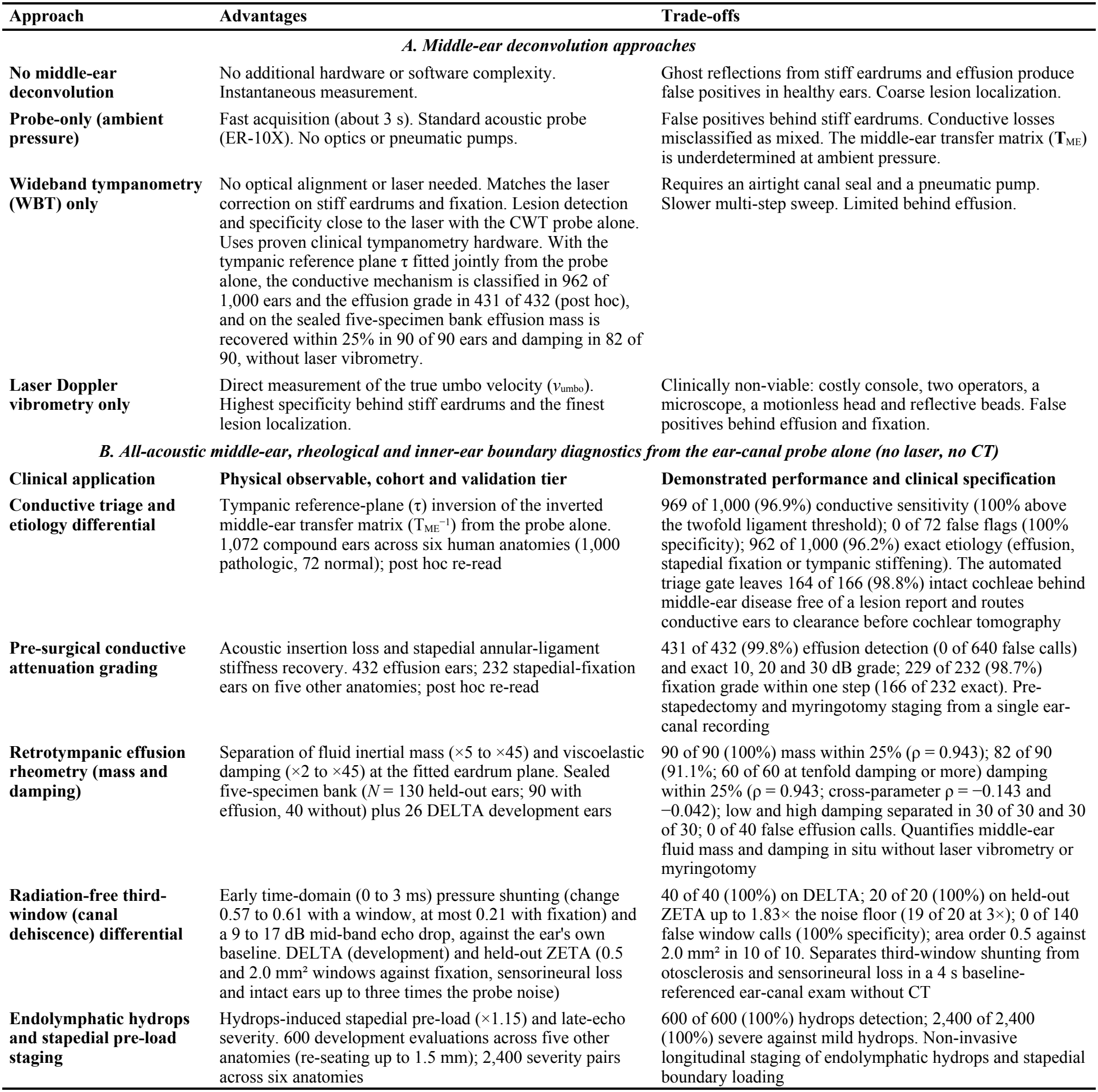
Comparison of middle-ear deconvolution approaches. (A) Approaches to removing the middle ear’s transfer function from ear-canal recordings before the cochlear reconstruction. (B) Middle-ear, effusion and inner-ear boundary diagnostics read from the ear-canal probe alone in the virtual trial.

**Table S7.**
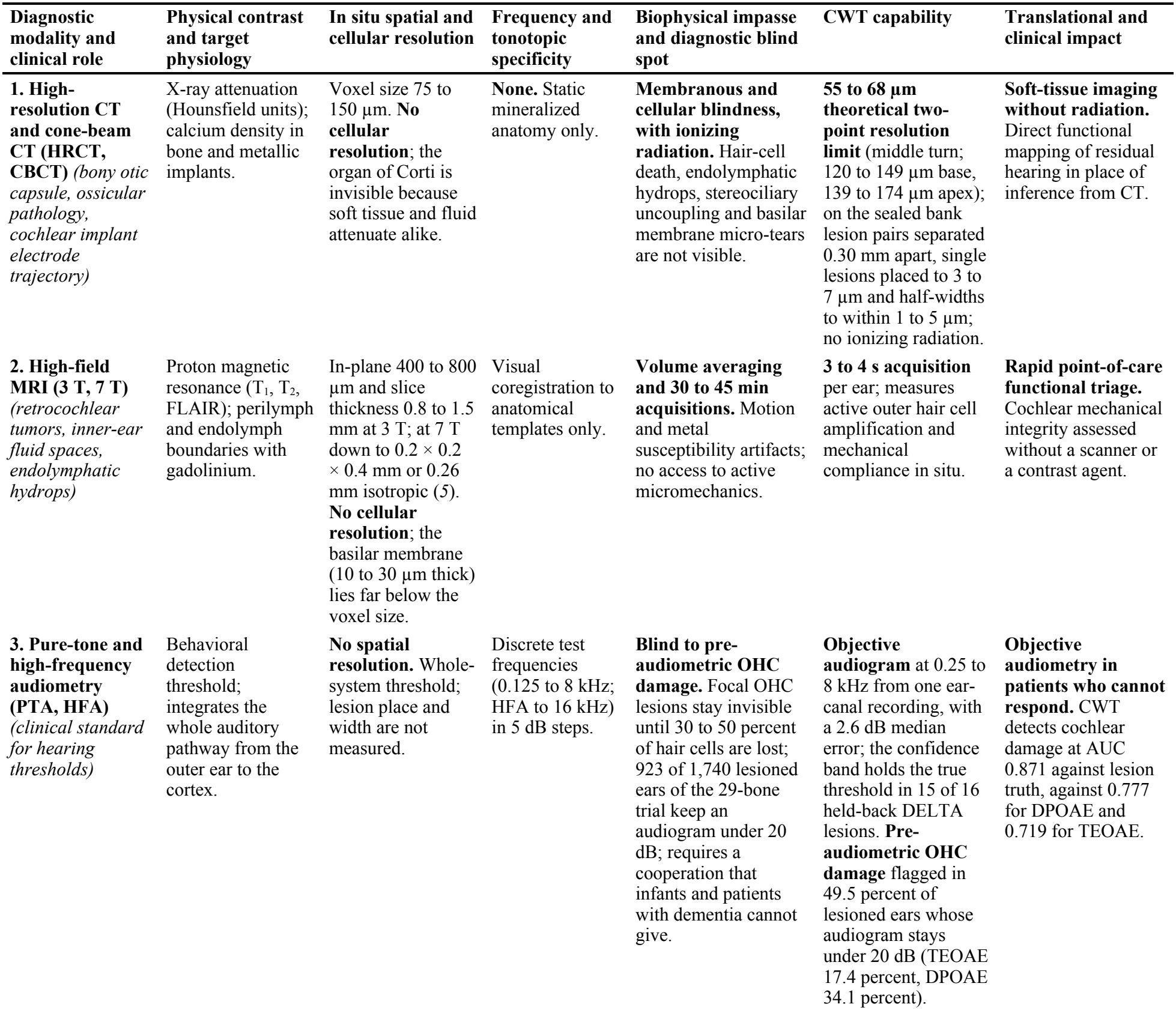
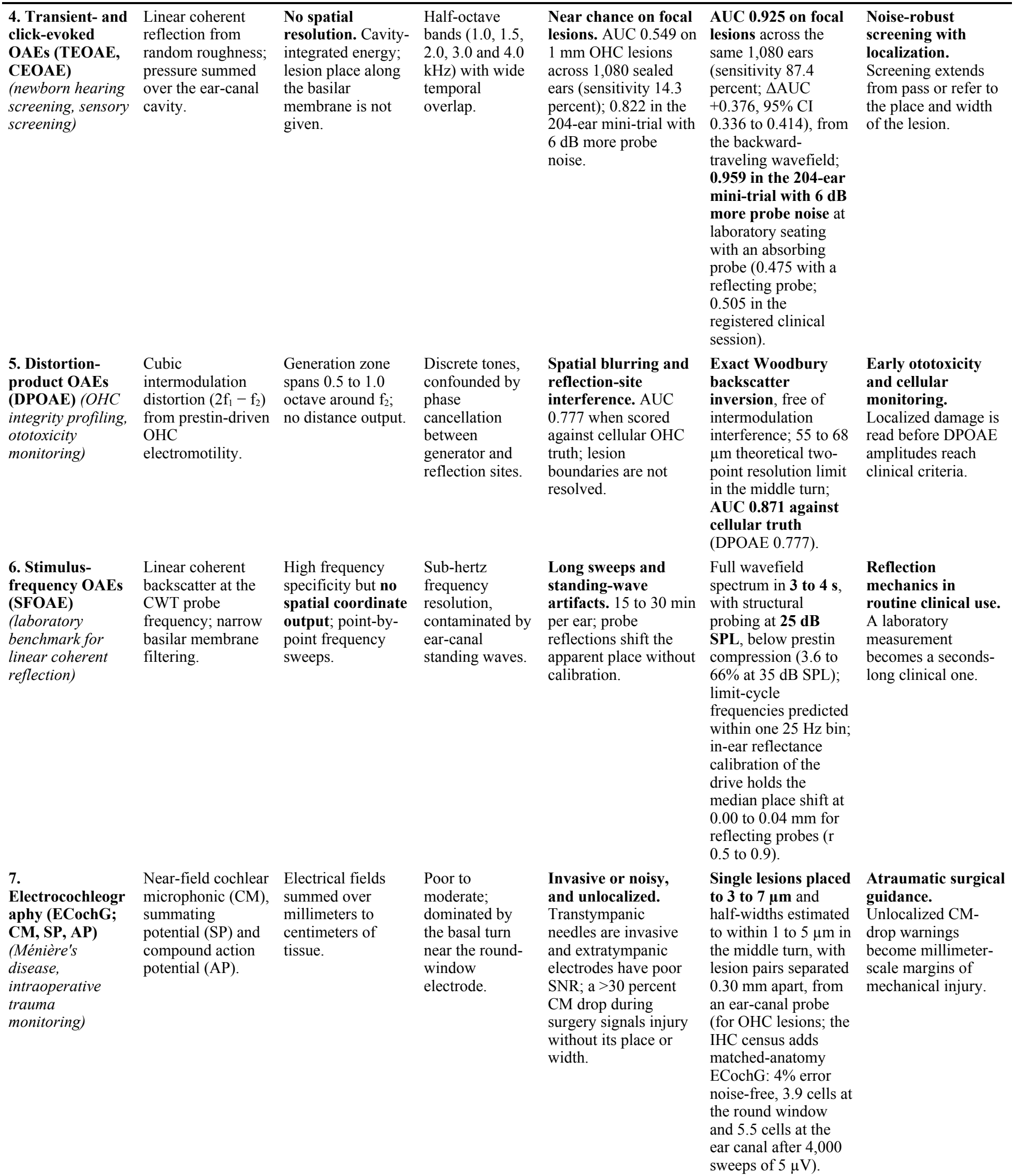
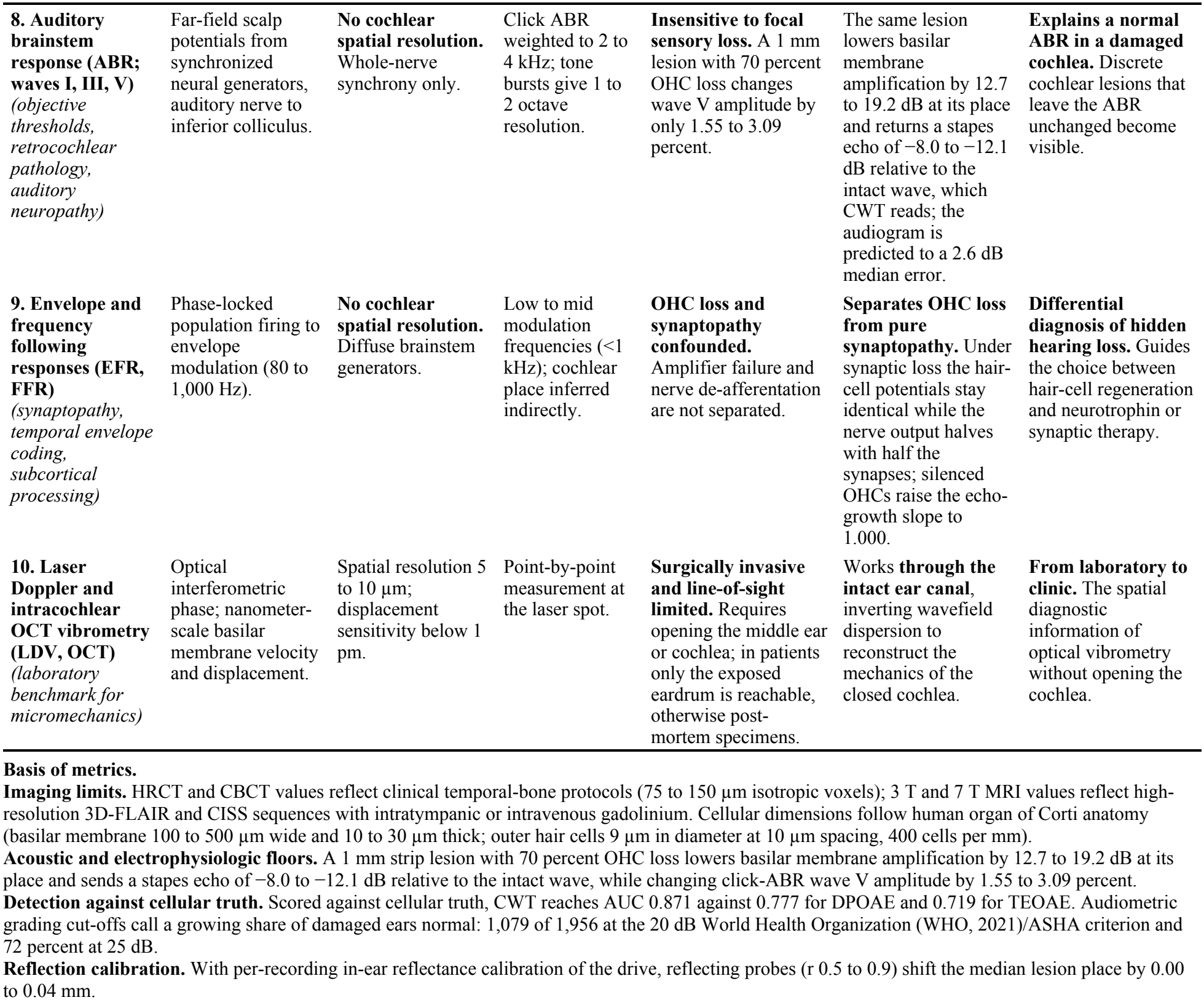
Comparative benchmarks of current cochlear diagnostic modalities and Cochlear Wavefield Tomography. Current clinical and laboratory modalities compared by physical contrast, spatial resolution and diagnostic impasse, with the corresponding capability of Cochlear Wavefield Tomography (CWT). ASHA, American Speech-Language-Hearing Association; AUC, area under the receiver operating characteristic curve; CI, confidence interval; CISS, constructive interference in steady state; FLAIR, fluid-attenuated inversion recovery; IHC, inner hair cell; OAE, otoacoustic emission; OHC, outer hair cell; SNR, signal-to-noise ratio.

**Table S8.**
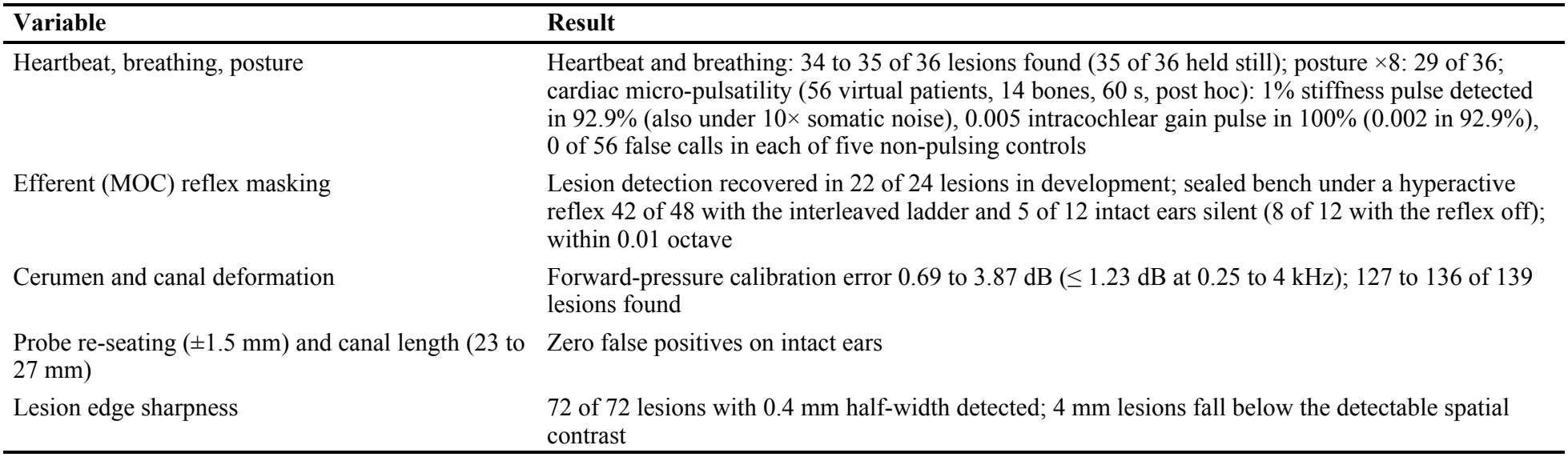
Robustness of Cochlear Wavefield Tomography to physiological and acquisition variables.

**Table S9.**
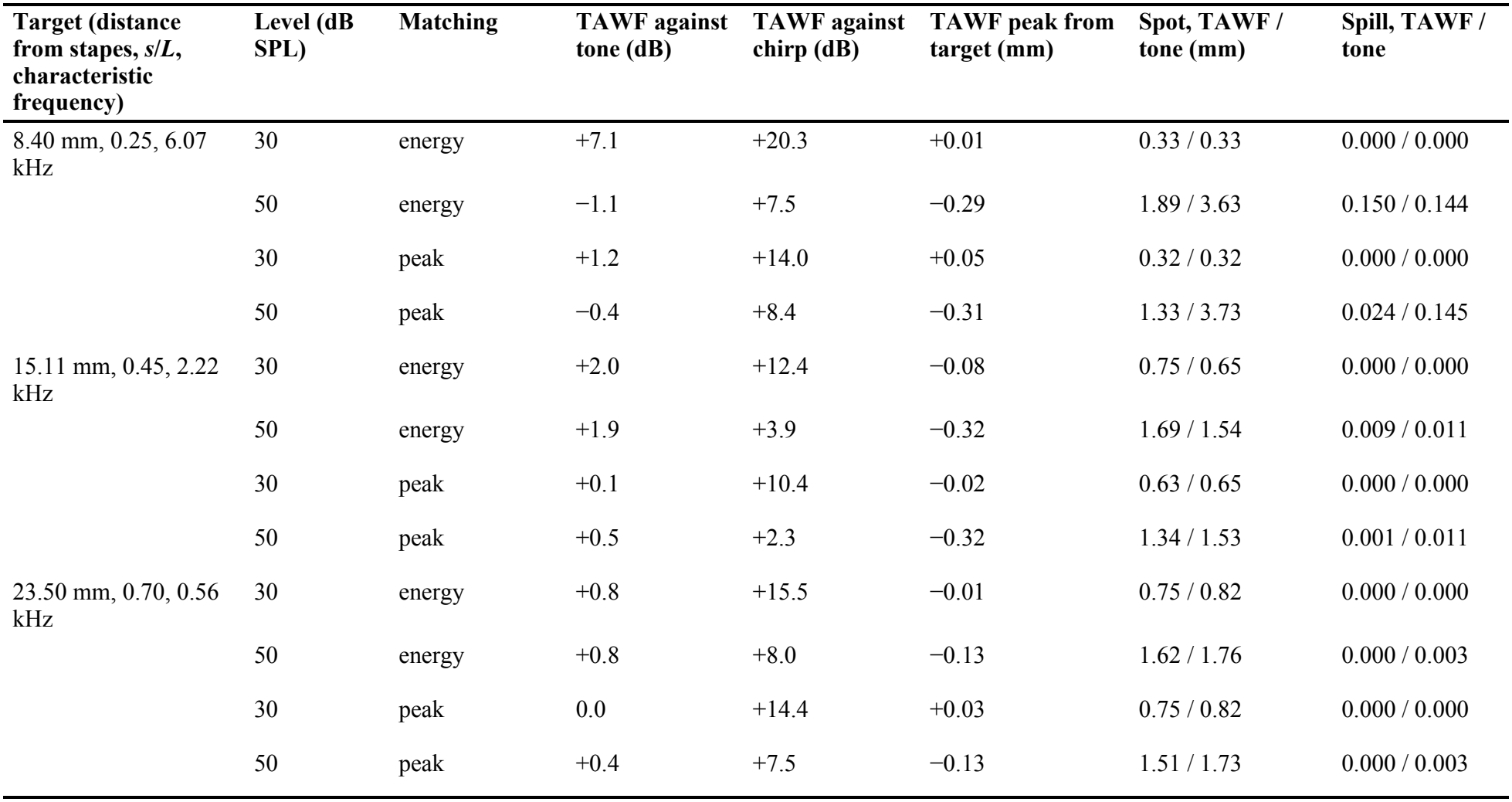
Targeted Acoustic Wavefield Focusing (TAWF) of basilar-membrane motion at the base, middle and apex of the cochlea. DELTA coarse build; each TAWF stimulus computed on the same ear’s model. Matching: every stimulus at the energy of a 20 ms chirp whose root mean square sets the level (energy), or at that chirp’s peak ear-canal pressure (peak). Gains compare peak basilar-membrane velocity at the target section. Peak from target: place of the largest velocity, refined by a quadratic fit across sections, minus the target’s place. Spot: width at half the largest velocity. Spill: share of sections farther than 1 mm from the target moving above half the target’s peak.

**Table S10.**
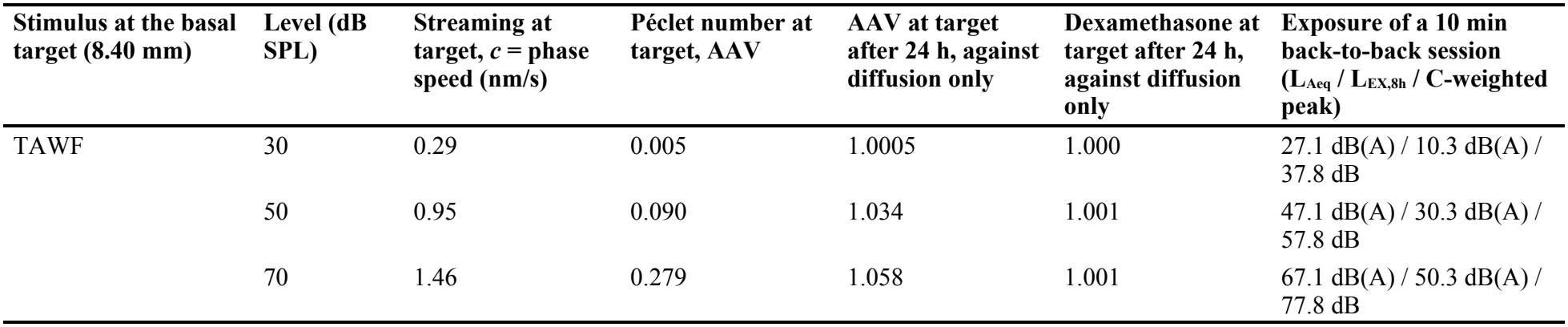
Round-window solute transport and acoustic exposure under TAWF playback. One-dimensional advection-diffusion-clearance along the DELTA duct with the round-window concentration held at 1 and the streaming speed (3/4)|*v*|²/*c* from the computed basilar-membrane velocity, *c* the traveling wave’s local phase speed; with *c* = 1500 m/s every streaming speed and Péclet number is about a thousandfold smaller. Péclet number: streaming speed times the TAWF spot width over the diffusion coefficient (AAV-sized particle, *D* = 2.0 × 10^−11^ m²/s; dexamethasone 0.7 × 10^−9^ m²/s; clearance 1.5 × 10^−4^ s^−1^), continuous playback. By diffusion alone the AAV-sized particle reaches 1 × 10^−10^ of the round-window concentration at 8.40 mm after 72 h, and dexamethasone 0.02. Exposure: each stimulus repeated 25 times per second for 10 min; every protocol lies below every ISO 1999 onset level of noise-induced threshold shift, and the acoustic power entering the ear under TAWF at 70 dB SPL (4 × 10^−12^ W) bounds the heating at 4 × 10^−10^ K. AAV, adeno-associated virus; TAWF, Targeted Acoustic Wavefield Focusing.

**Table S11.**
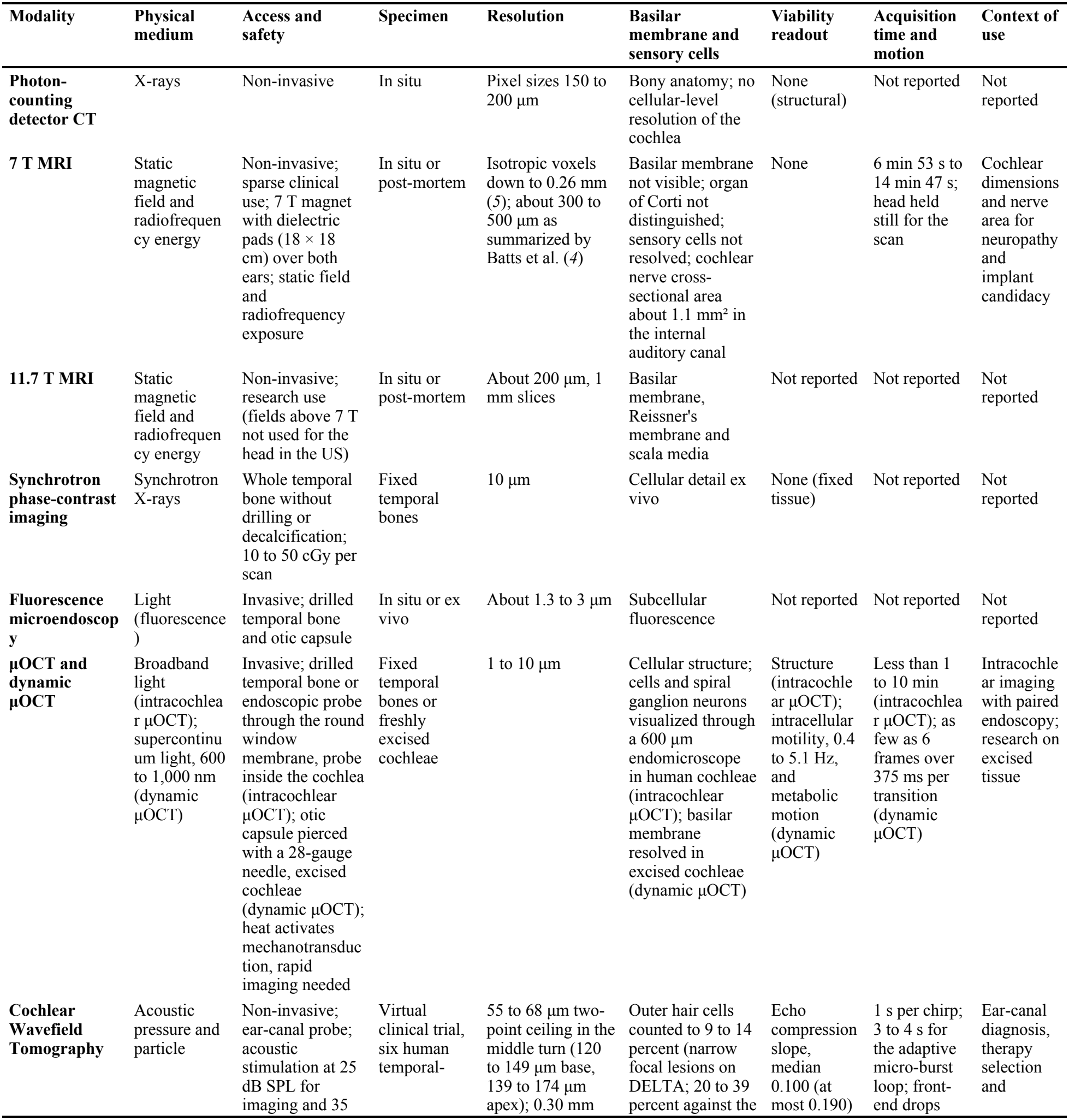
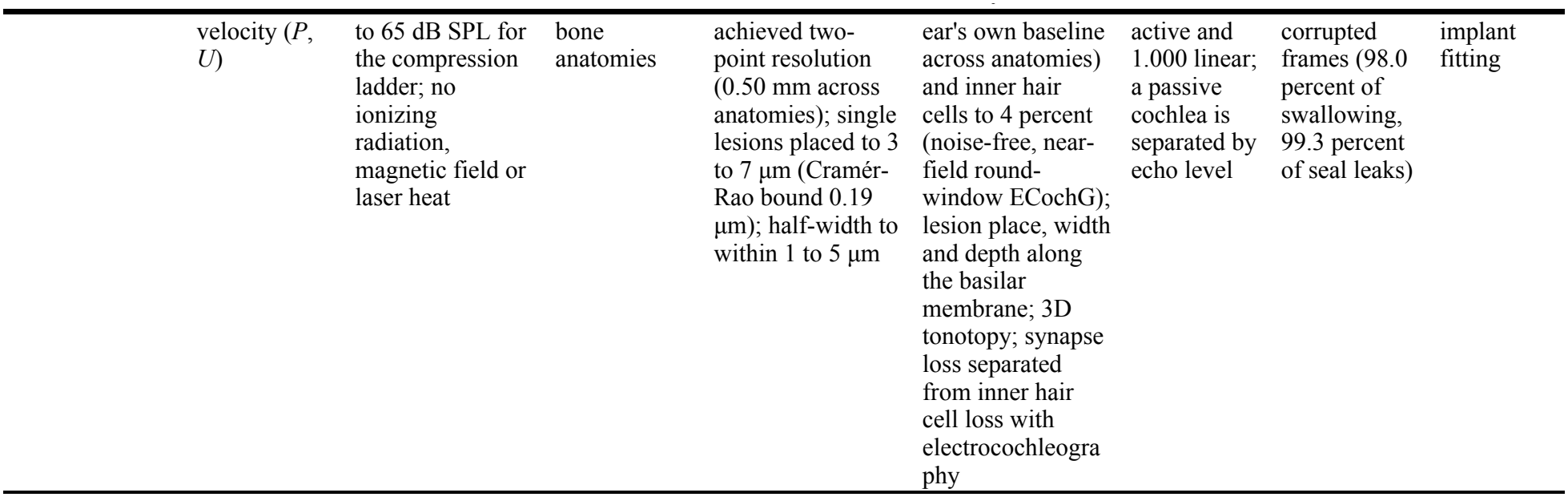
Imaging modalities for the human inner ear compared with Cochlear Wavefield Tomography. Values for existing modalities from Batts et al. (*4*); 7 T MRI voxel size, acquisition time, nerve area, setting and context of use from Aphiwatthanasumet et al. (*5*), eight normal-hearing volunteers; dynamic μOCT from Schulz-Hildebrandt et al. (*7*) and Batts et al. (*4*); CWT values from this virtual clinical trial. The two 7 T MRI resolutions come from these two sources. Ears behind effusion and fixation are flagged as conductive in 968 of 1,000 cases (969 of 1,000 on a post hoc re-read with the tympanic reference plane fitted, which classifies the mechanism in 962 of 1,000 and the effusion grade in 431 of 432, and leaves 164 of 166 intact cochleae free of a lesion report under the conductive triage gate). Not reported, no value in the cited sources; ECochG, electrocochleography; OCT, optical coherence tomography; μOCT, micro-optical coherence tomography.

**Table S12.**
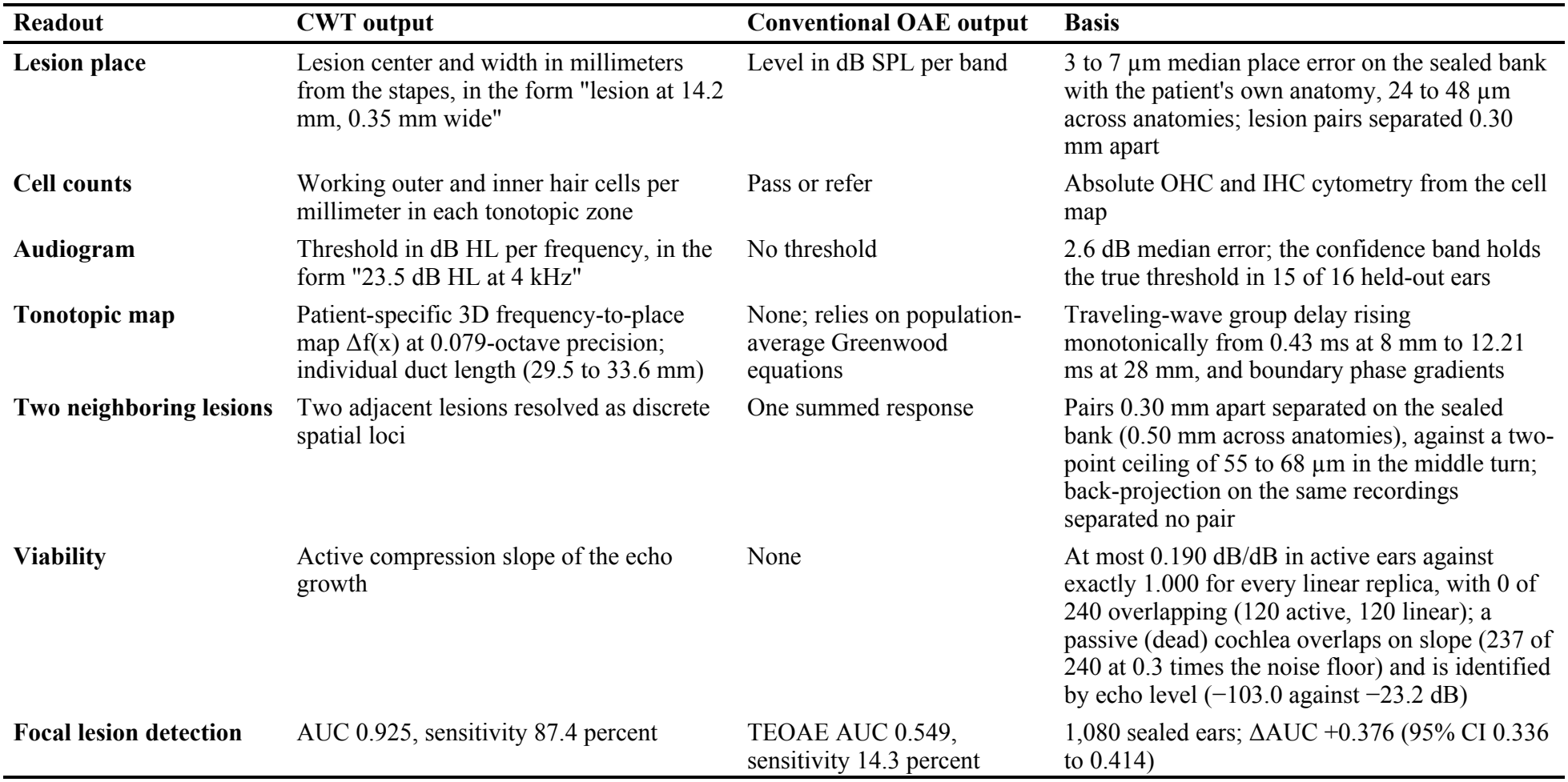
Outputs of Cochlear Wavefield Tomography and conventional otoacoustic emissions.

**Table S13.**
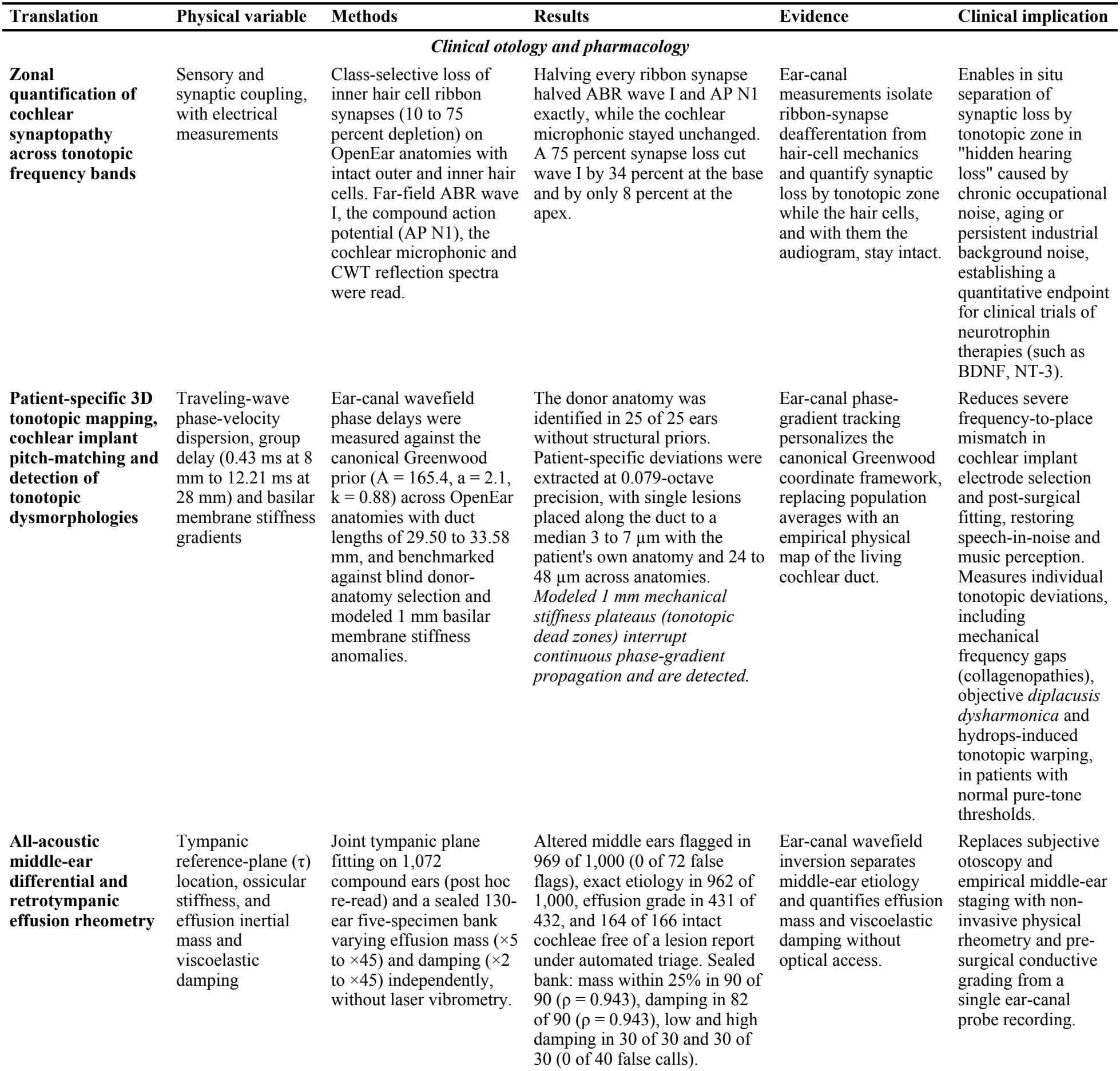
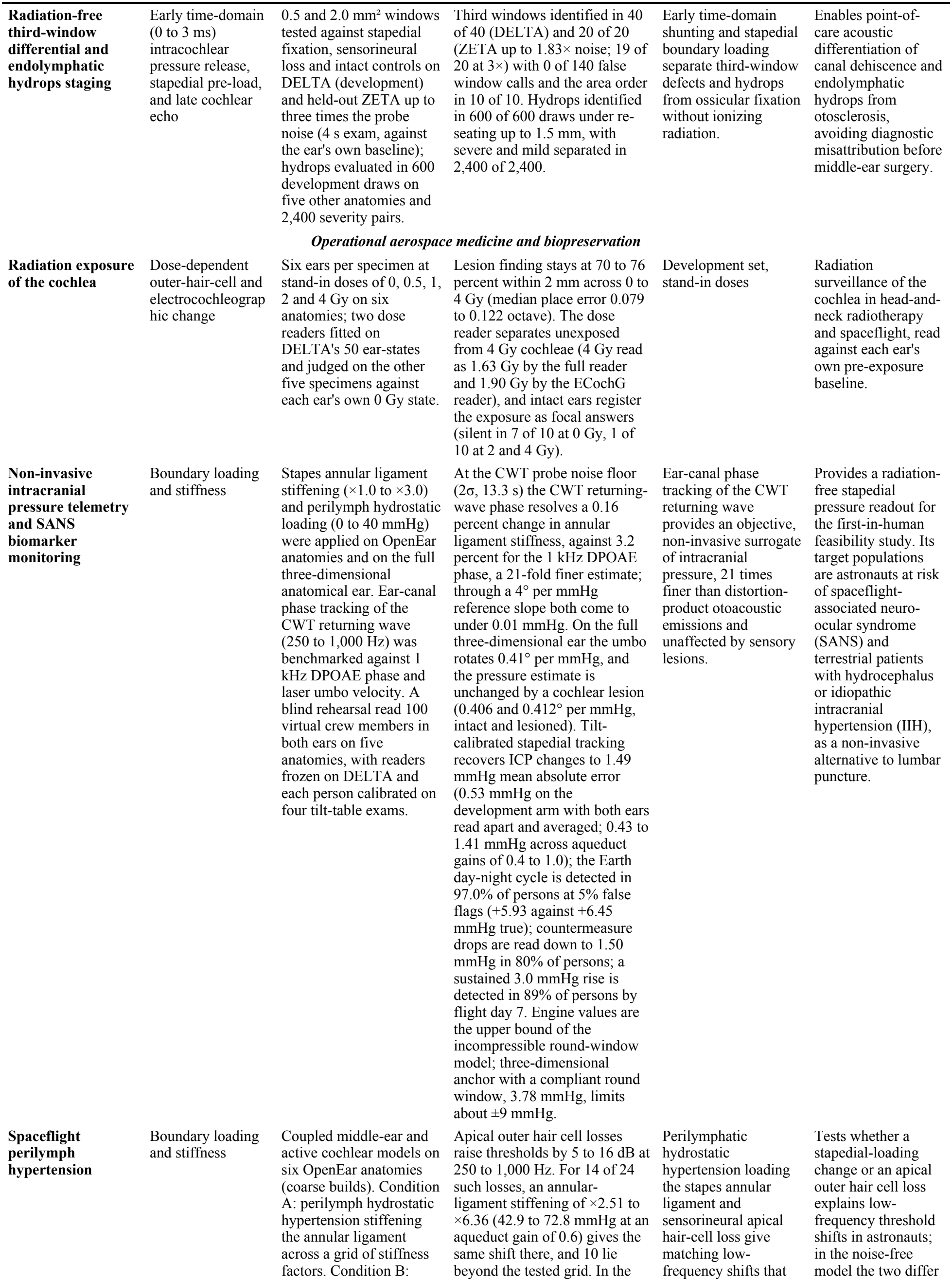
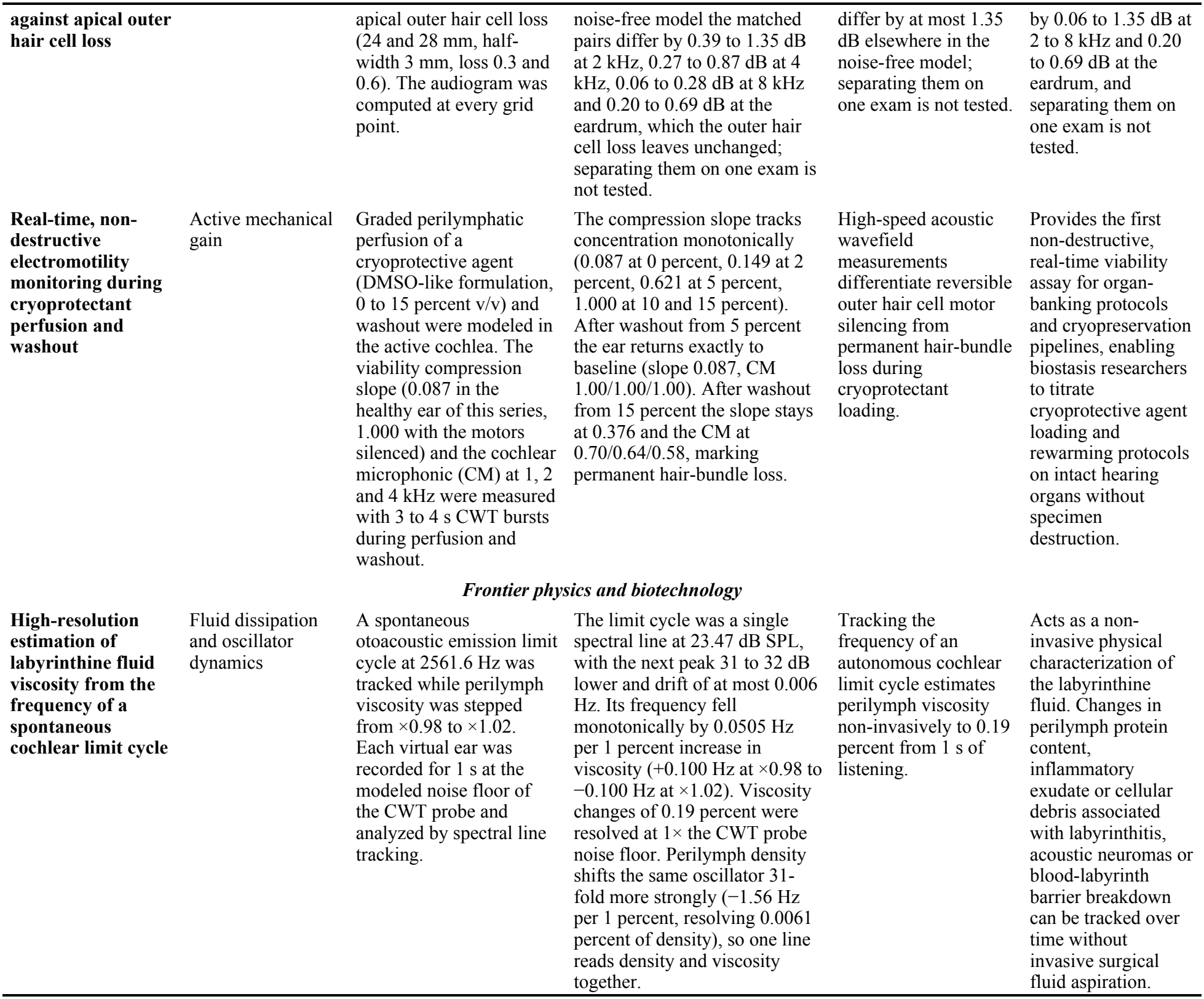
Clinical translations of Cochlear Wavefield Tomography. Virtual clinical trials on OpenEar human anatomies. Each row gives the translation, the physical variable, how it was tested, what was measured, the evidence it establishes and its clinical implication. ABR, auditory brainstem response; AP, action potential; BDNF, brain-derived neurotrophic factor; DPOAE, distortion-product otoacoustic emission; ECochG, electrocochleography; ICP, intracranial pressure; NT-3, neurotrophin-3.

**Table S14.**
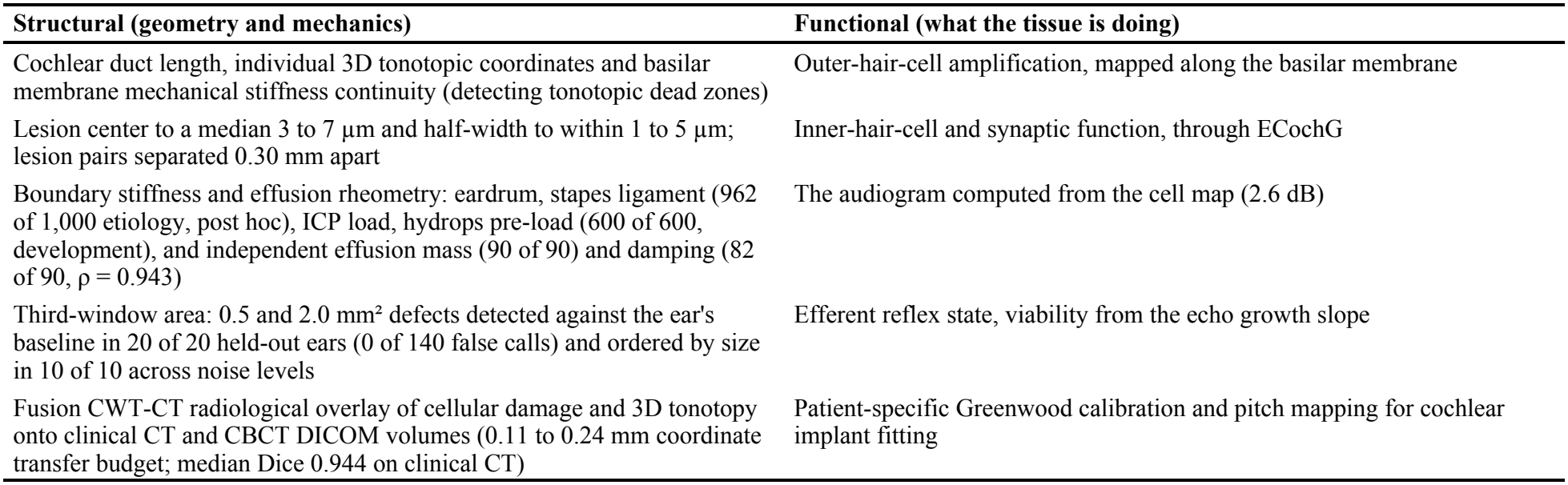
Main readouts of Cochlear Wavefield Tomography.

**Table S15.**
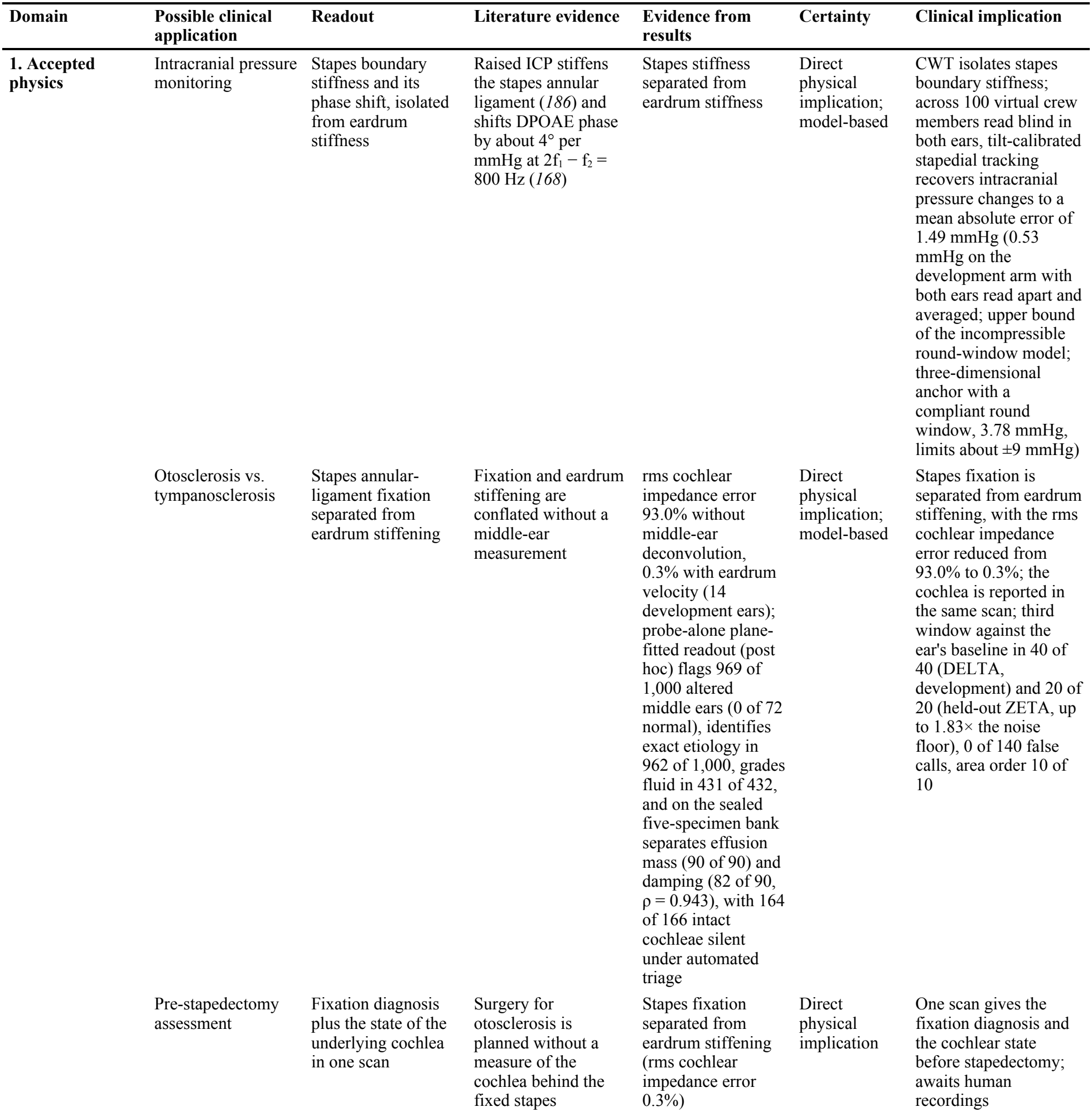
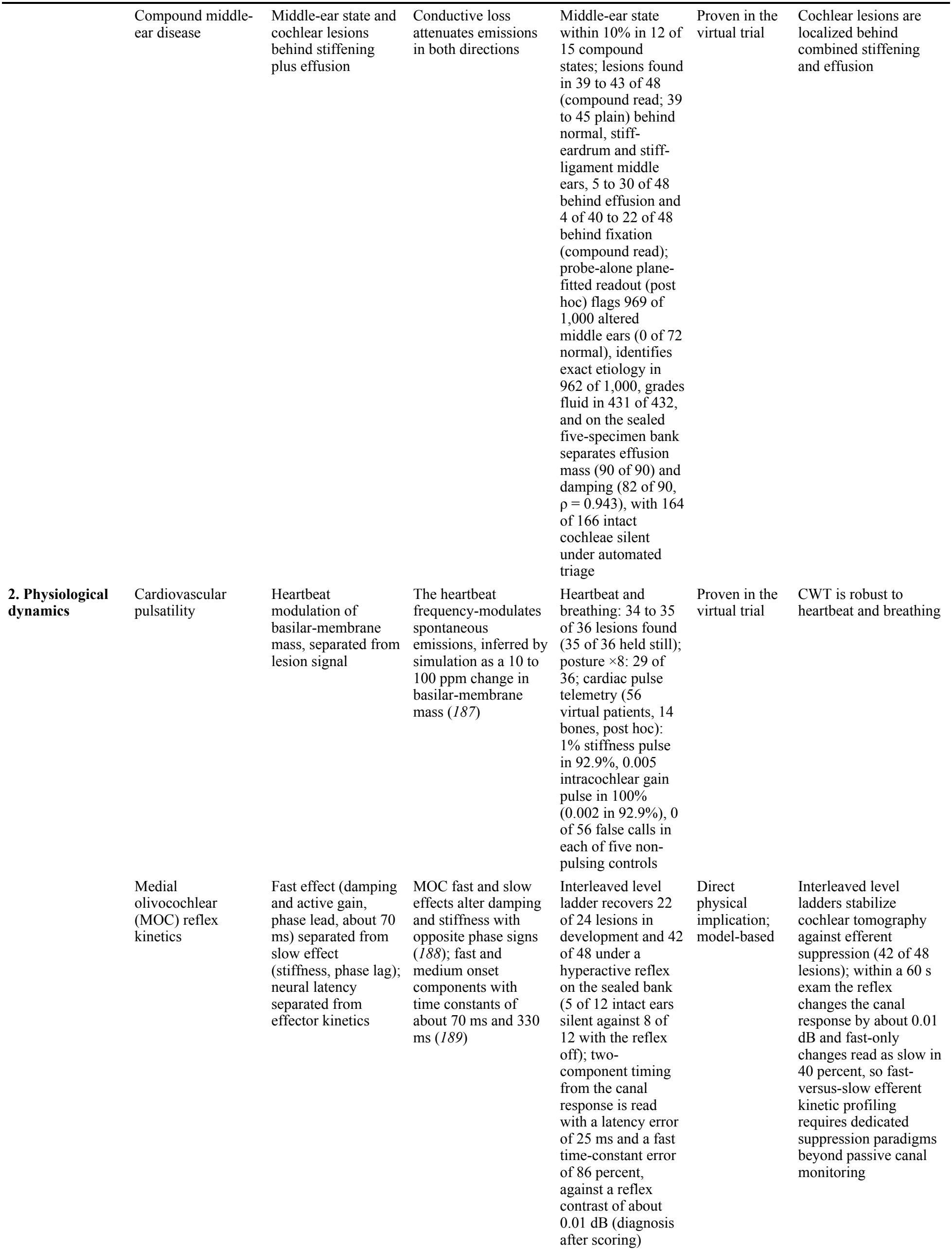
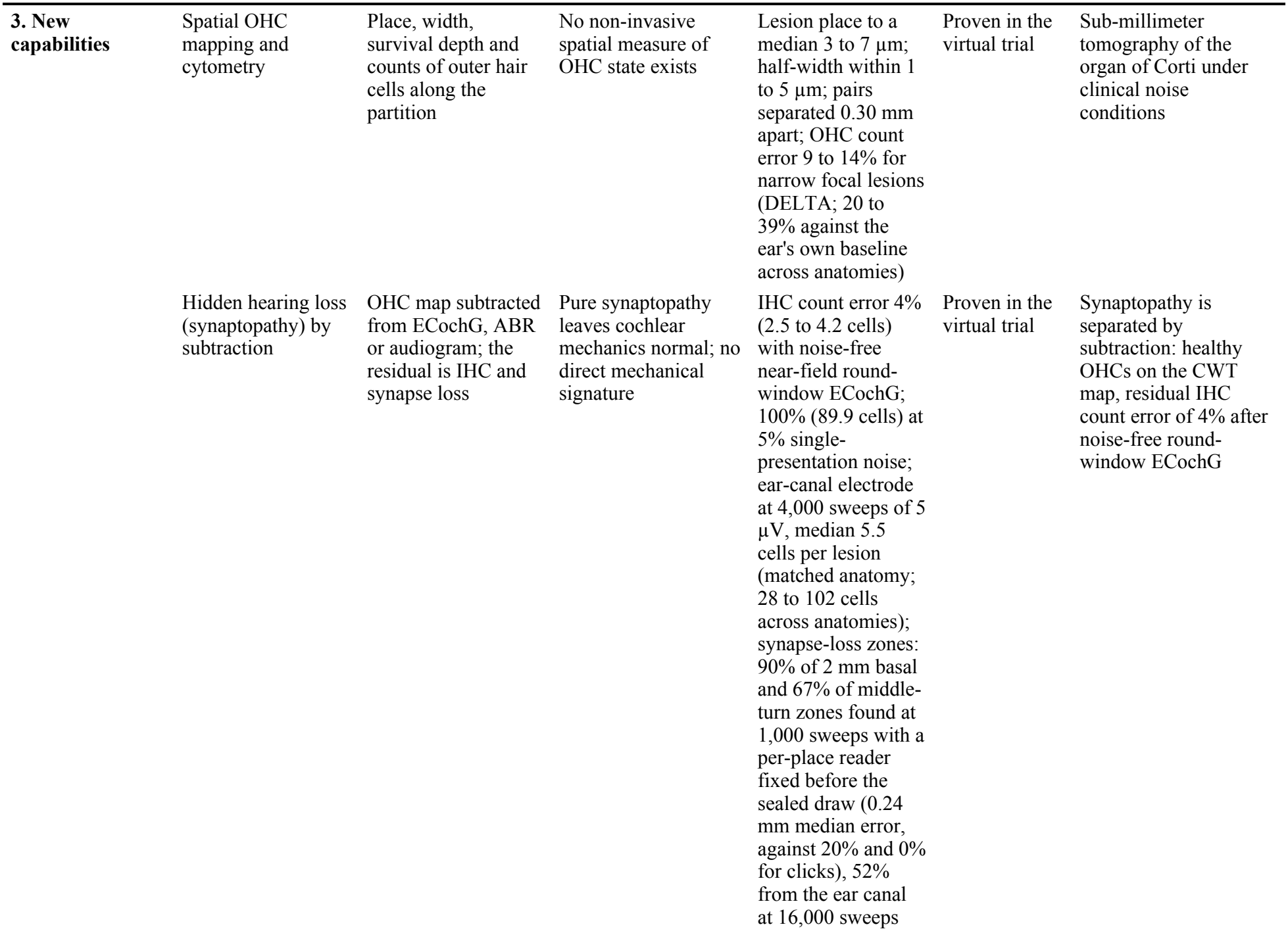
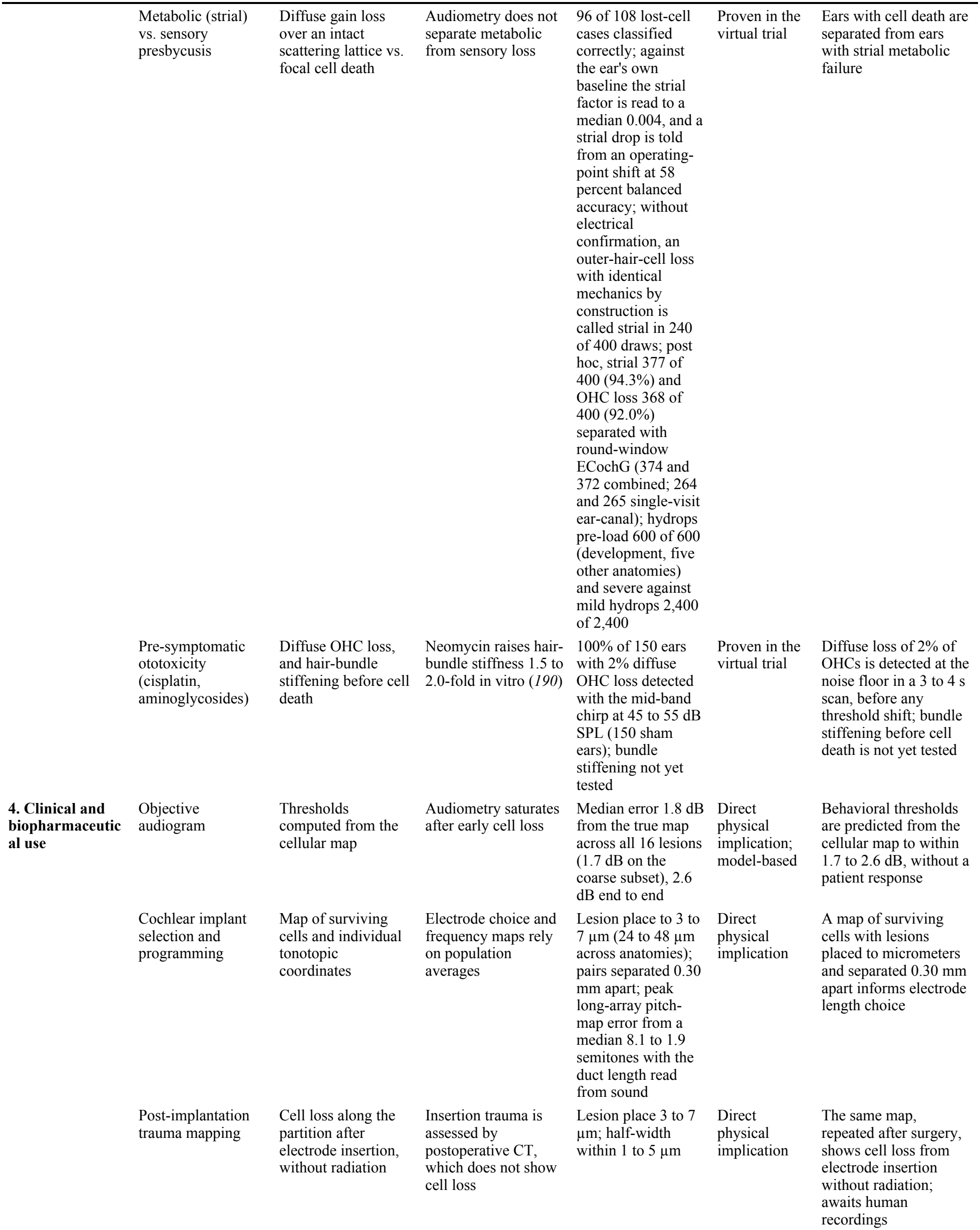
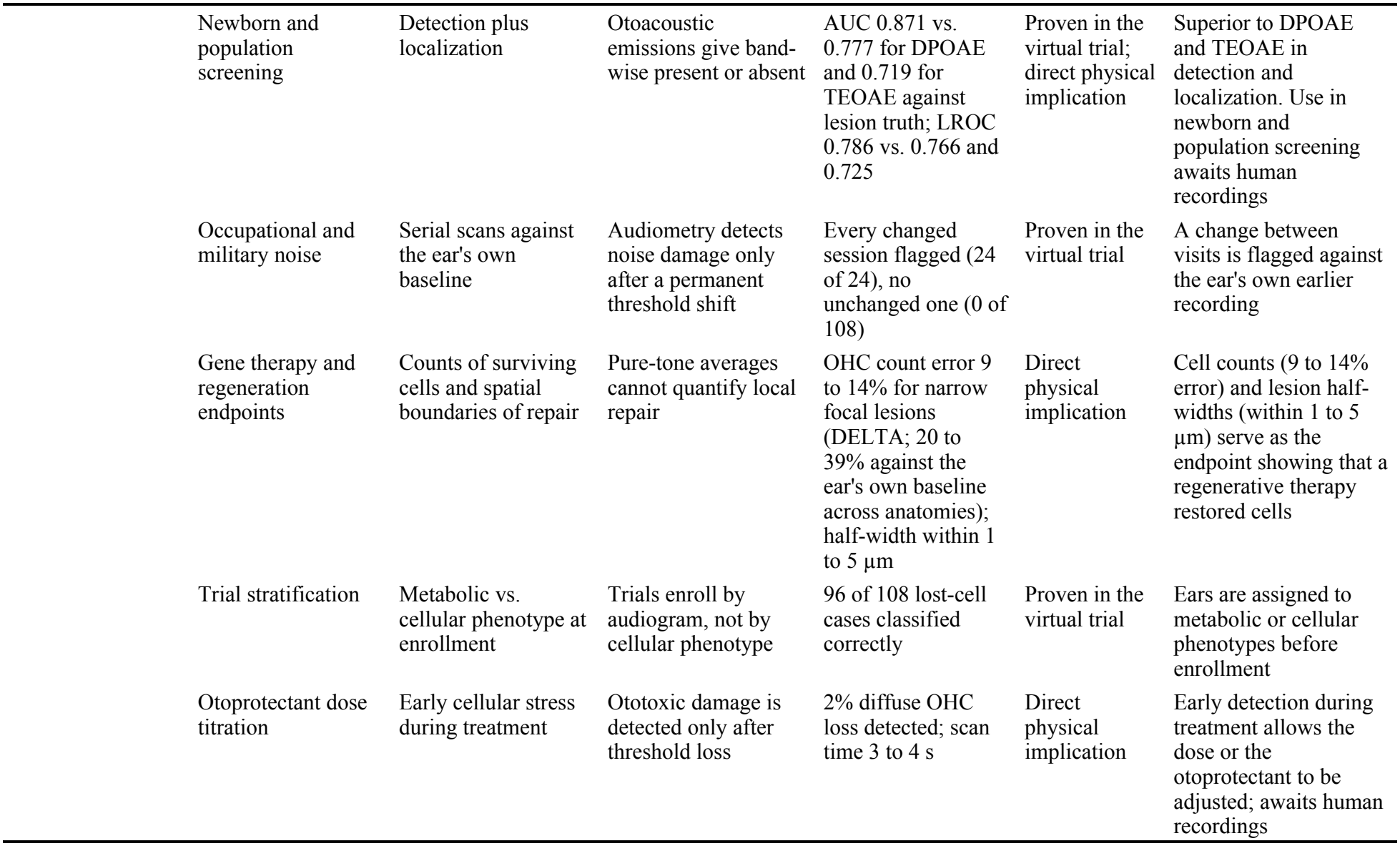
Translational implications of Cochlear Wavefield Tomography. Certainty. Proven in the virtual trial: verified on the platform under clinical noise conditions. Direct physical implication: rests on physics already shown; awaits human recordings. Model-based: the result depends on the model’s own thresholds, mappings or development data. Evidence from results comes from the virtual clinical trial benchmarks. ABR, auditory brainstem response; AUC, area under the receiver operating characteristic curve; DPOAE, distortion-product otoacoustic emission; ECochG, electrocochleography; ICP, intracranial pressure; IHC, inner hair cell; LROC, localization receiver operating characteristic; OHC, outer hair cell; TEOAE, transient-evoked otoacoustic emission.

**Table S16.**
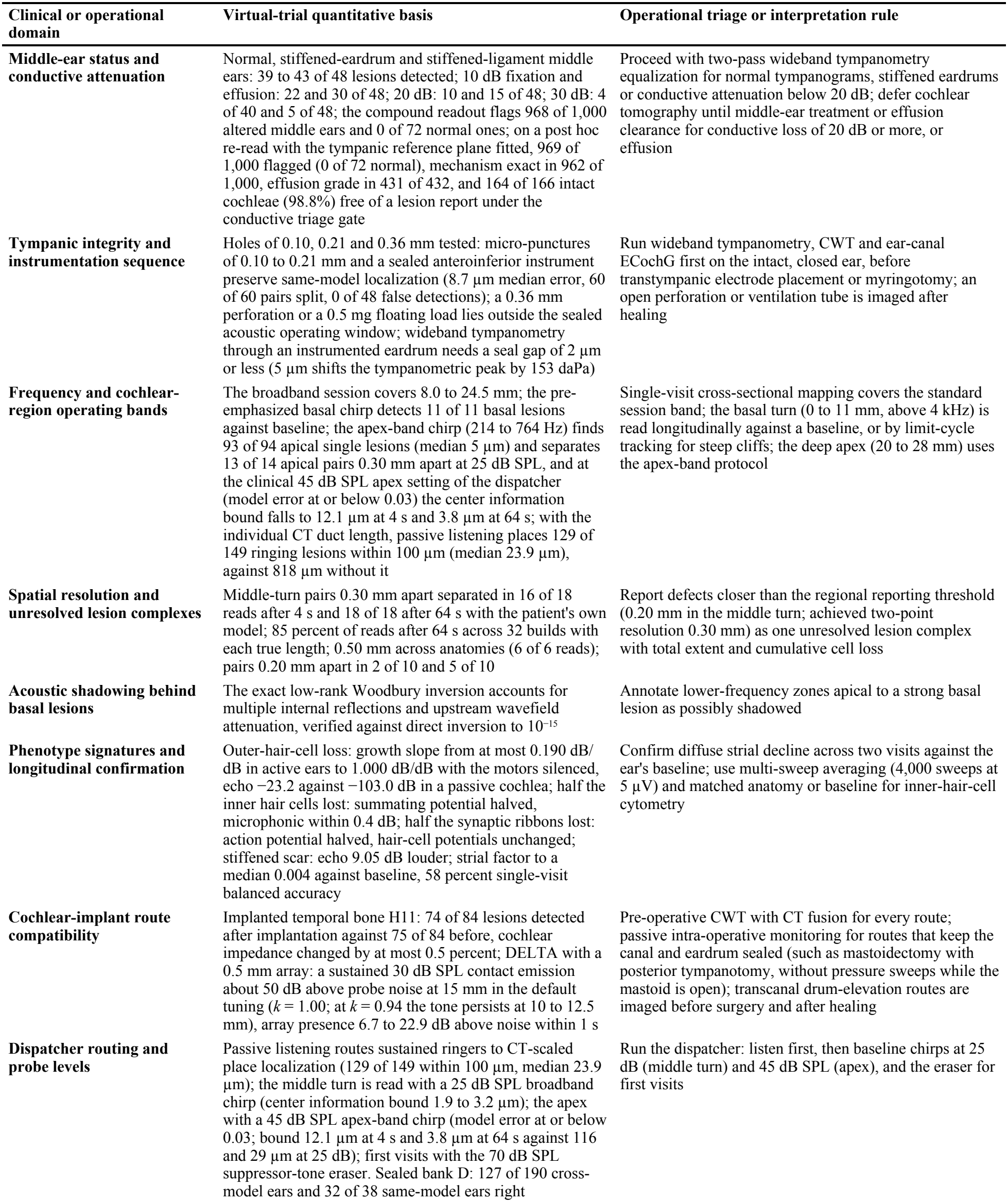
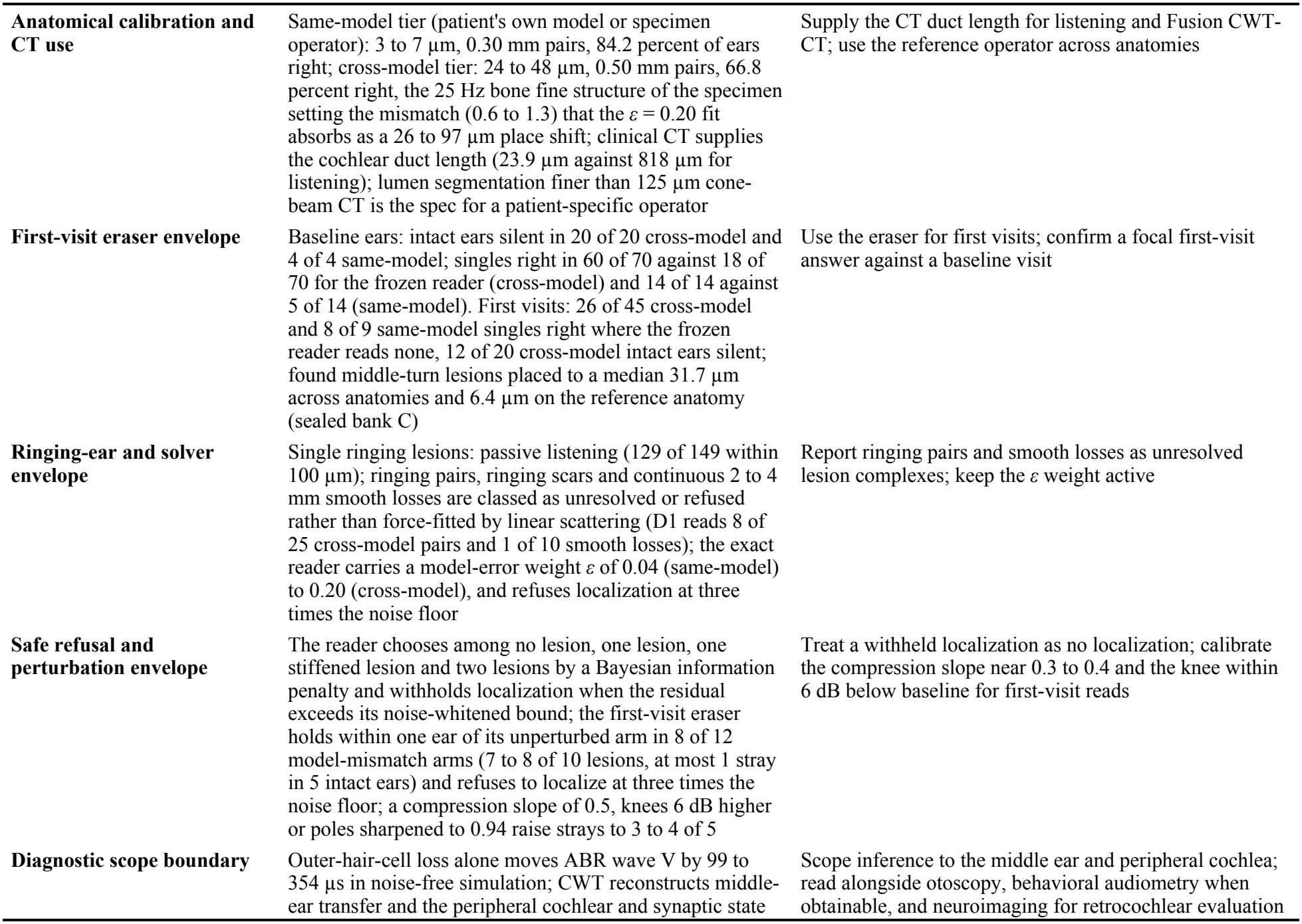
Virtual-trial-derived clinical operating envelope, triage thresholds and readout interpretation rules for the planned first-in-human feasibility study. Clinically actionable operating boundaries, triage thresholds and readout safeguards derived from the sealed virtual clinical trial cohorts, for the planned first-in-human feasibility study. ABR, auditory brainstem response; CT, computed tomography; ECochG, electrocochleography.

**Table S17.**
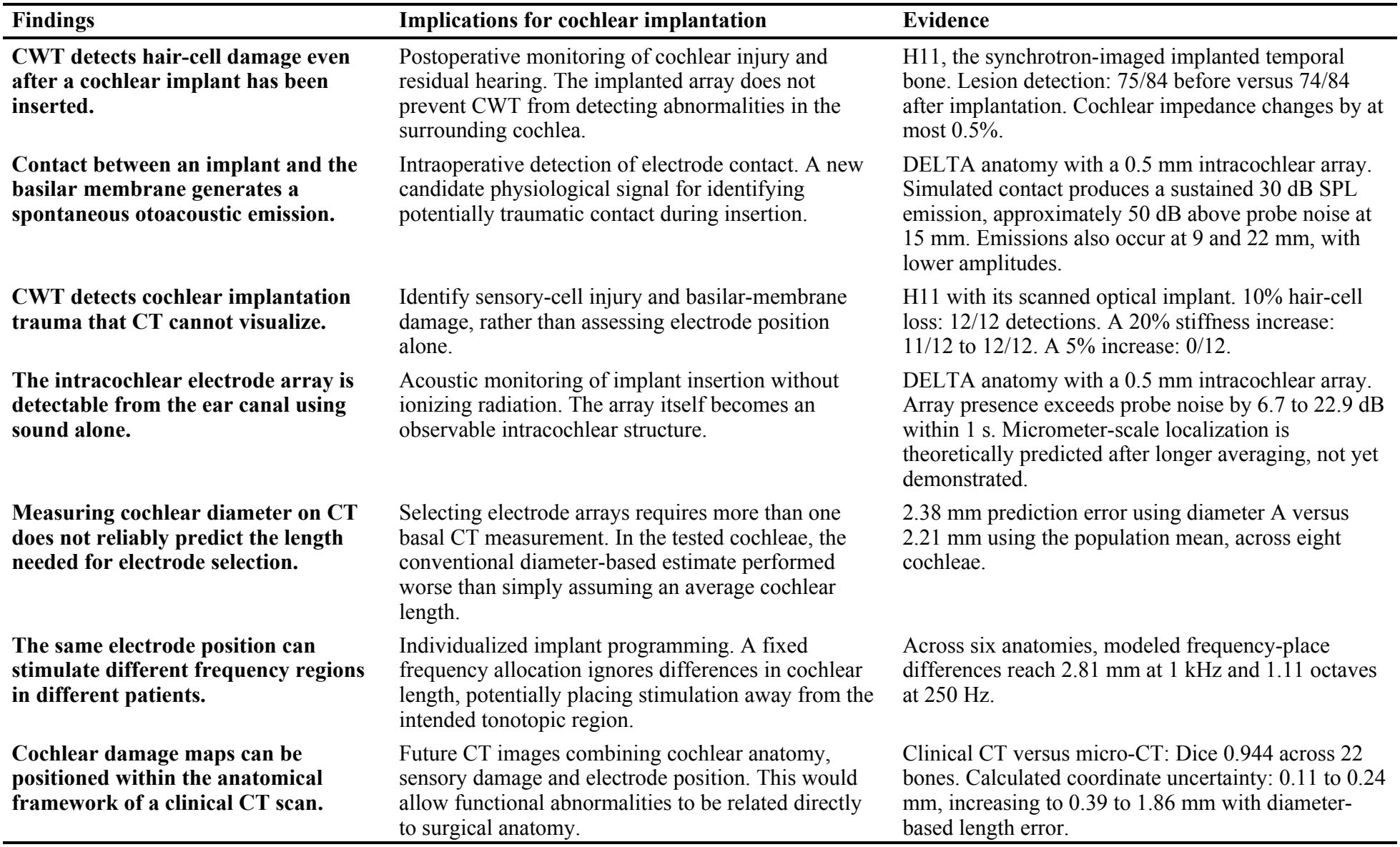
CWT in cochlear implantation, with new capabilities, surgical consequences and quantitative evidence. Results of the blinded virtual clinical trial. H11 is a human temporal bone implanted with a 49-LED optical cochlear implant and imaged by synchrotron CT at 12.37 µm. From this scan CWT-Auris built two ears on one mesh, without and with the scanned implant carrier in scala tympani; the carrier follows the scanned strip within 0.19 mm and stays at least 0.09 mm from the scala wall. The CWT Reader Engine, fixed on the DELTA reference anatomy, read both ears (rows 1 and 3). Electrode contact (row 2) and array detection (row 4) are modeled with a cylindrical array of 0.5 mm diameter in scala tympani of the DELTA anatomy; emission and array levels are measured at the CWT probe, and the array signal at 55 dB SPL. Rows 5 and 6 come from the eight OpenEar cochleae and the six anatomies of CWT-Auris, and row 7 from 22 paired clinical CT and micro-CT human temporal bones. Abbreviations: CT, computed tomography; SPL, sound pressure level.

**Table S18.**
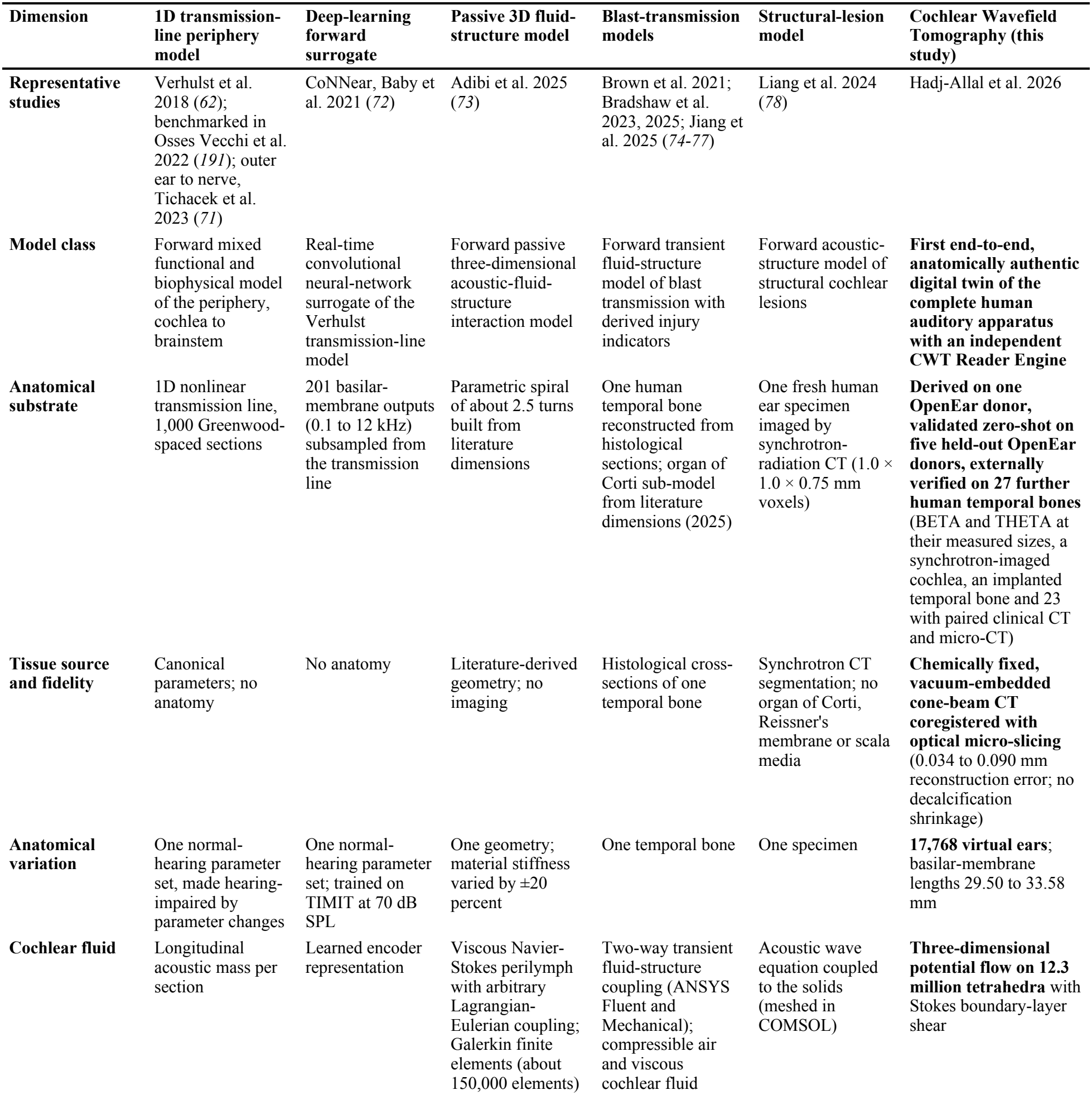
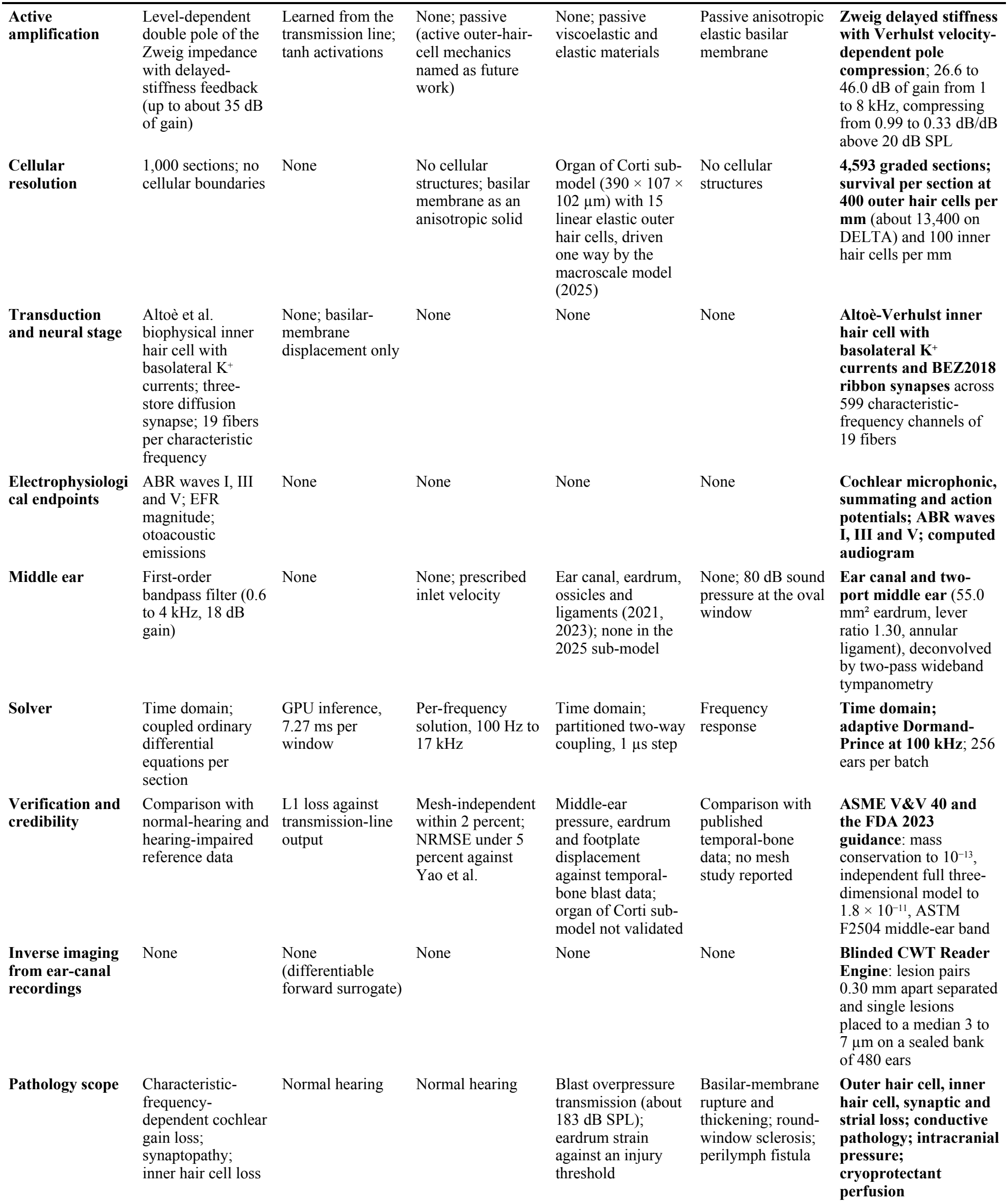
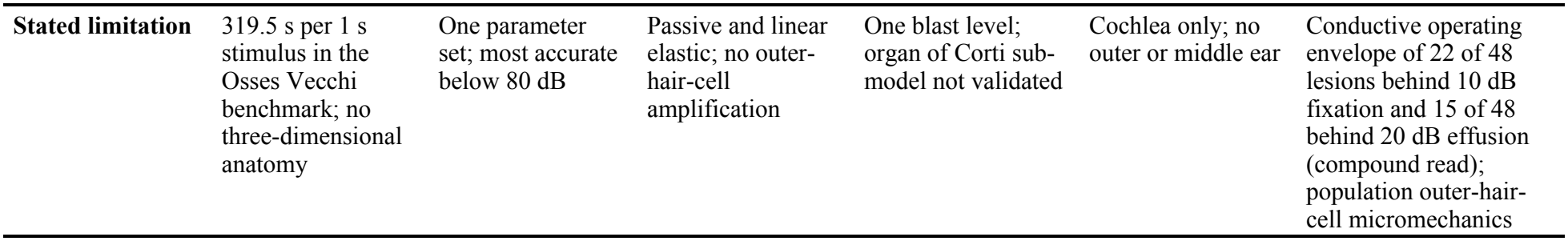
Comparative architecture, biological fidelity and credibility assessment of computational models of the human cochlea and ear. Representative computational models of the human cochlea and ear, compared with CWT-Auris and the CWT Reader Engine of Cochlear Wavefield Tomography. Entries for each published model follow that paper’s own description. A search of 42 candidate models (1999 to November 2026) found two separate families: passive three-dimensional finite-element ears from human imaging, ending at basilar-membrane motion (most complete, Jiang et al. (*77*)), and active time-domain signal chains on idealized one-dimensional cochleae, ending at the auditory nerve or brainstem (widest span, Tichacek et al. (*71*)). CWT-Auris is the first to unify them. Abbreviations: ABR, auditory brainstem response; CT, computed tomography; EFR, envelope-following response; GPU, graphics processing unit; NRMSE, normalized root-mean-square error; TIMIT, the TIMIT speech corpus.

**Table S19.**
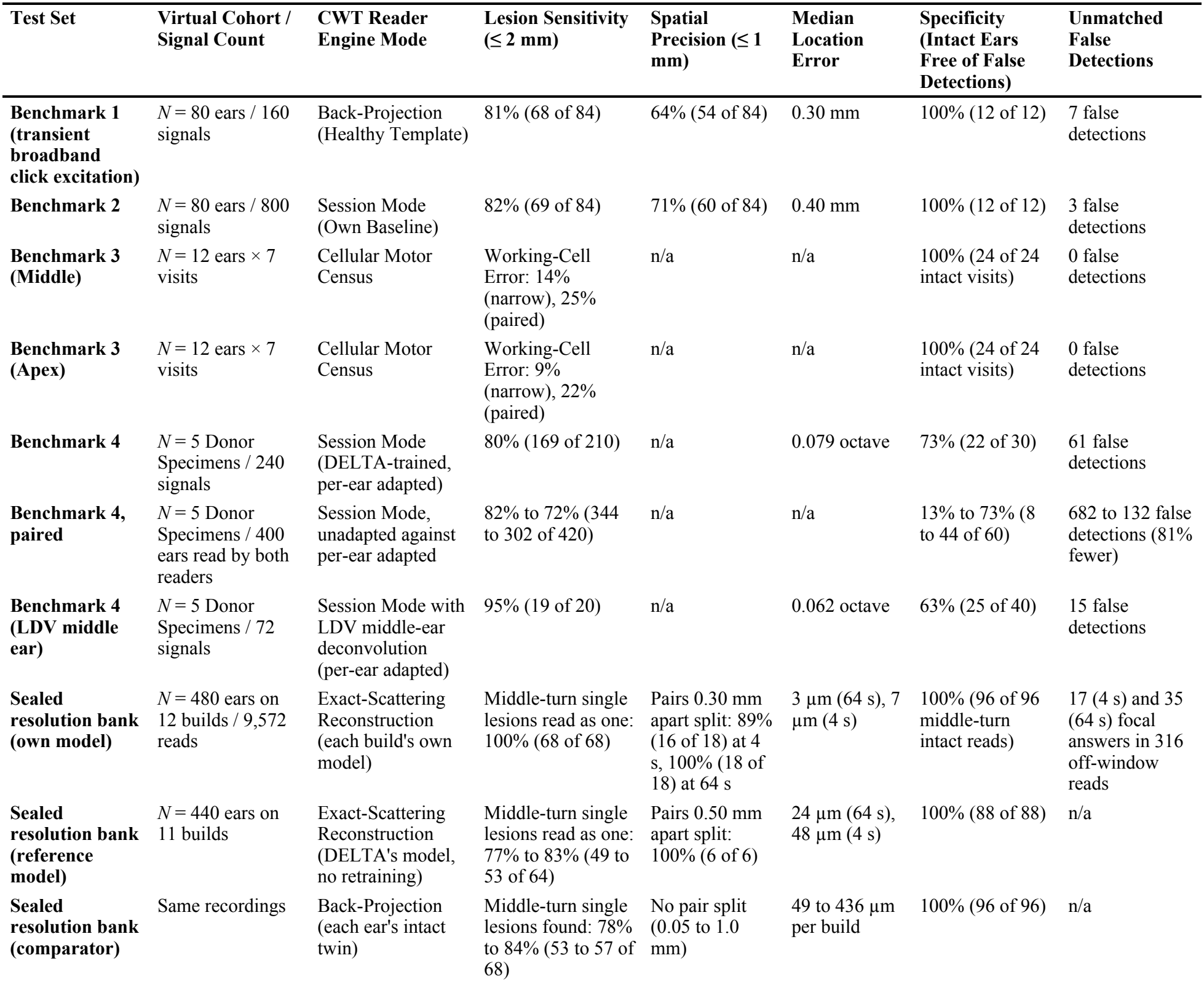
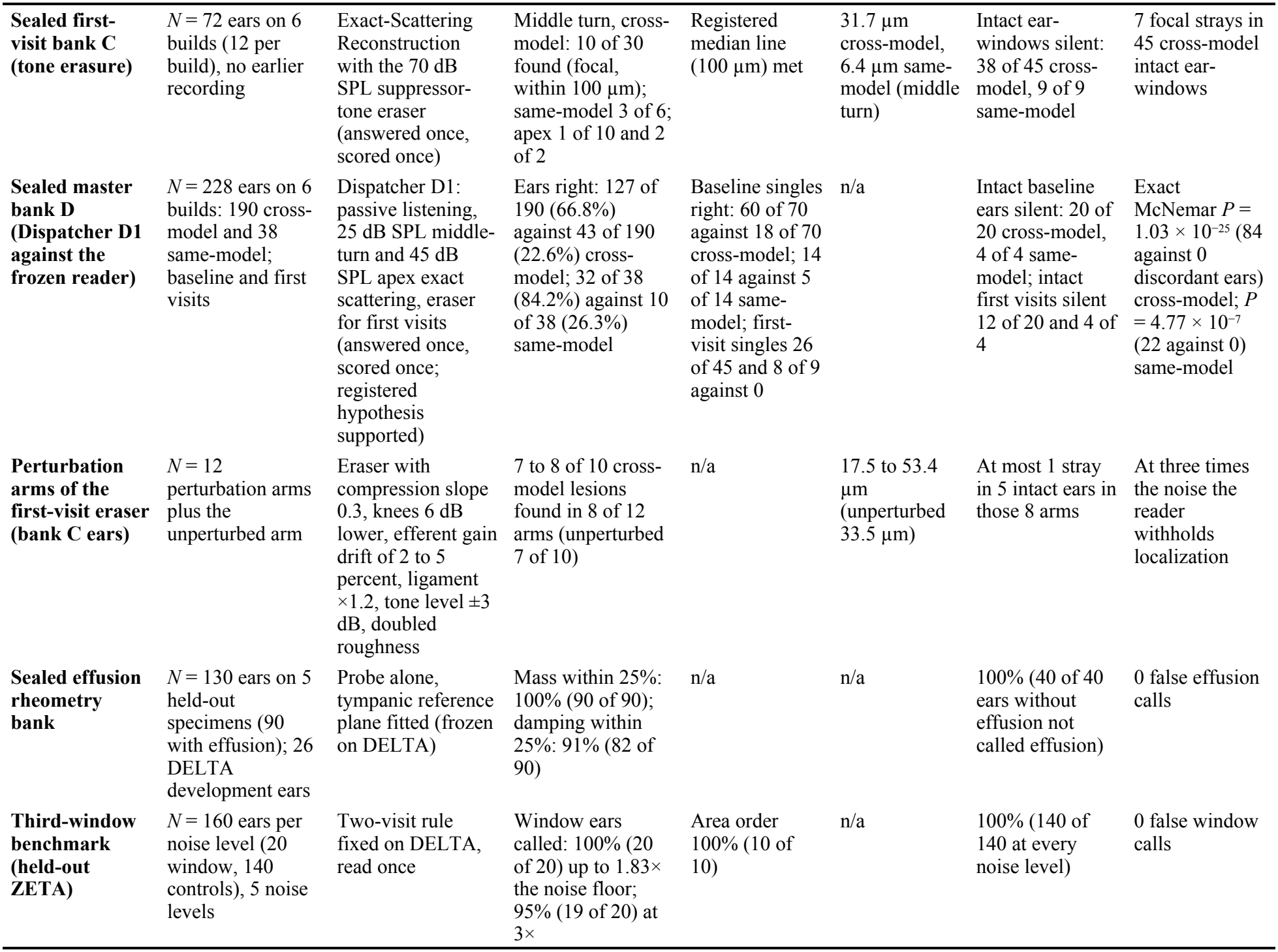
Cryptographically sealed benchmark performance scorecard. Each row summarizes a sealed test set evaluated by the locked CWT Reader Engine in the stated reconstruction mode, with blinded scoring against cellular ground truth. The 9,572 reads of the sealed resolution bank are the individual reconstructions of one blinded evaluation, unblinded and scored once. Benchmarks 1 and 2 hold 84 lesions and 12 intact ears, read by back-projection against a healthy template and in session mode against the ear’s own baseline. Benchmark 3 is the cellular motor census of the reference anatomy (12 ears, 7 visits each; specificity counted over intact visits). Benchmark 4 covers the five held-out donor specimens read by the DELTA-trained session reader with per-ear adaptation, unadapted against adapted, and with laser Doppler vibrometry (LDV) middle-ear deconvolution as the in-silico reference; its location error is given in octaves of characteristic frequency. The sealed resolution banks read 480 ears on 12 builds with each build’s own model, through DELTA’s model without retraining, and with the back-projection comparator. Bank C holds first-visit ears with no earlier recording, read with the 70 dB SPL suppressor-tone eraser; bank D holds 228 ears read by Dispatcher D1 (passive listening for ringing ears, exact scattering at 25 dB SPL in the middle turn and 45 dB SPL at the apex, eraser for first visits; registered hypothesis). Where a column does not apply, the cell gives the test set’s own endpoint (working-cell error, ears right, place error); n/a, not applicable.

**Table S20.**
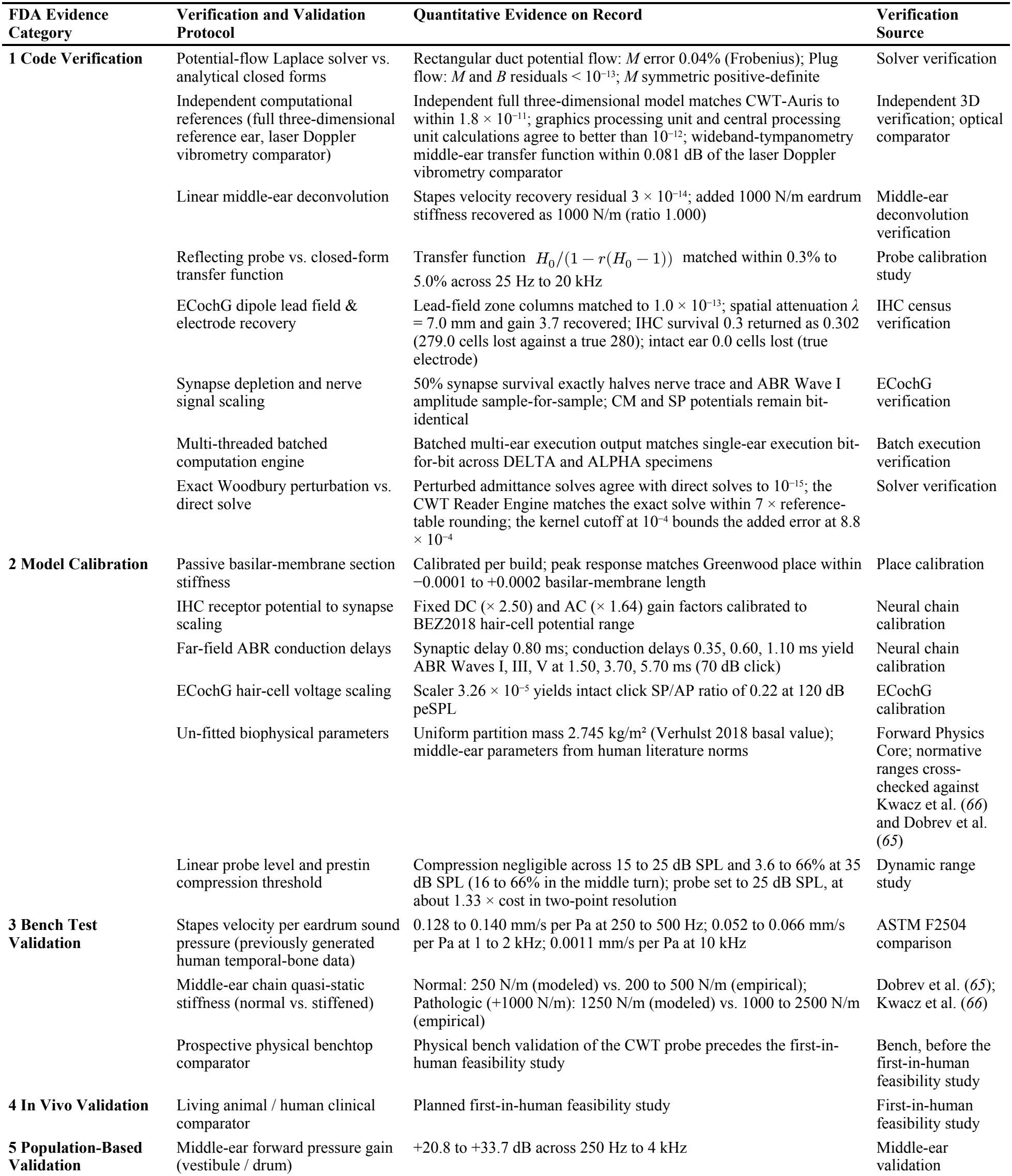
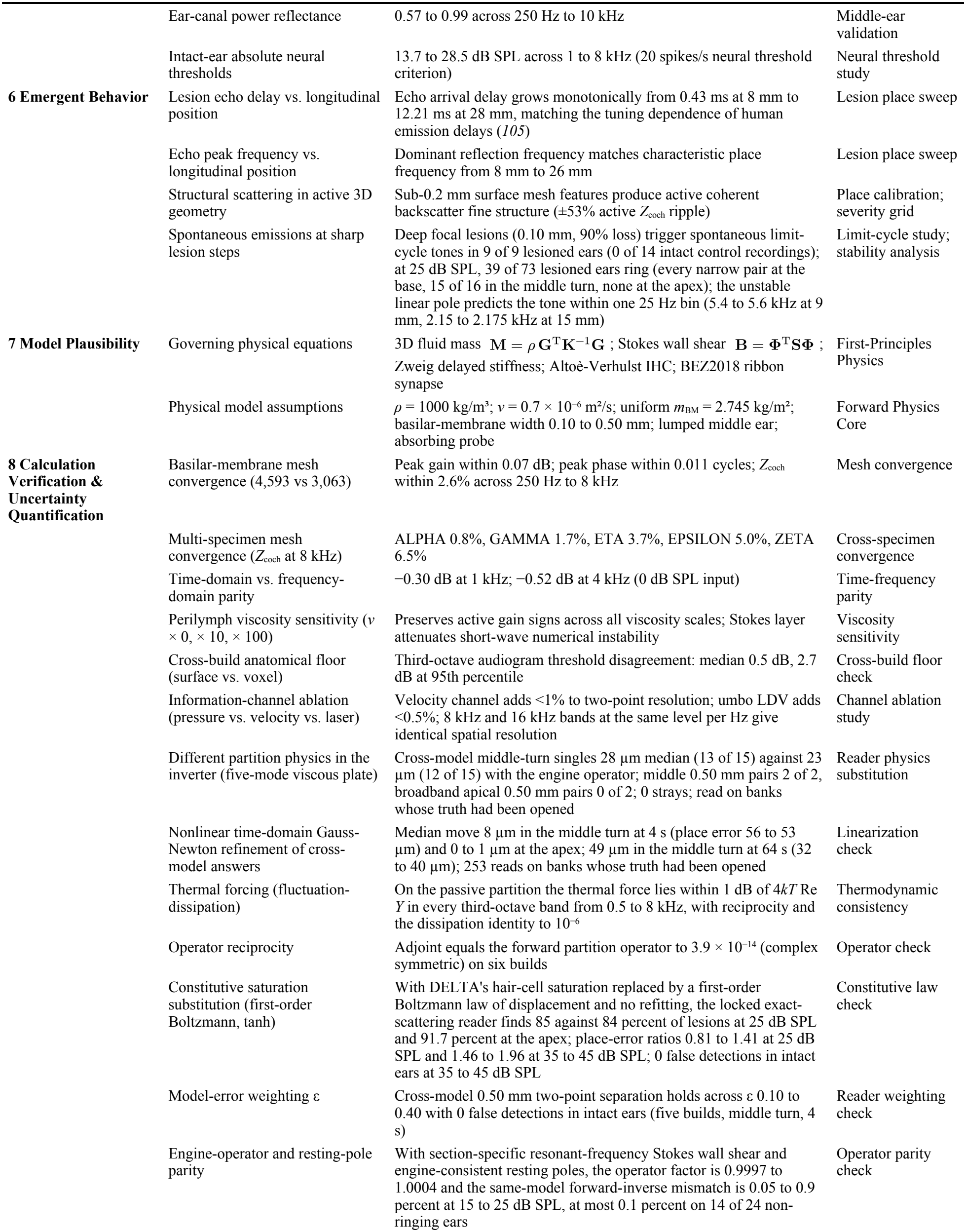
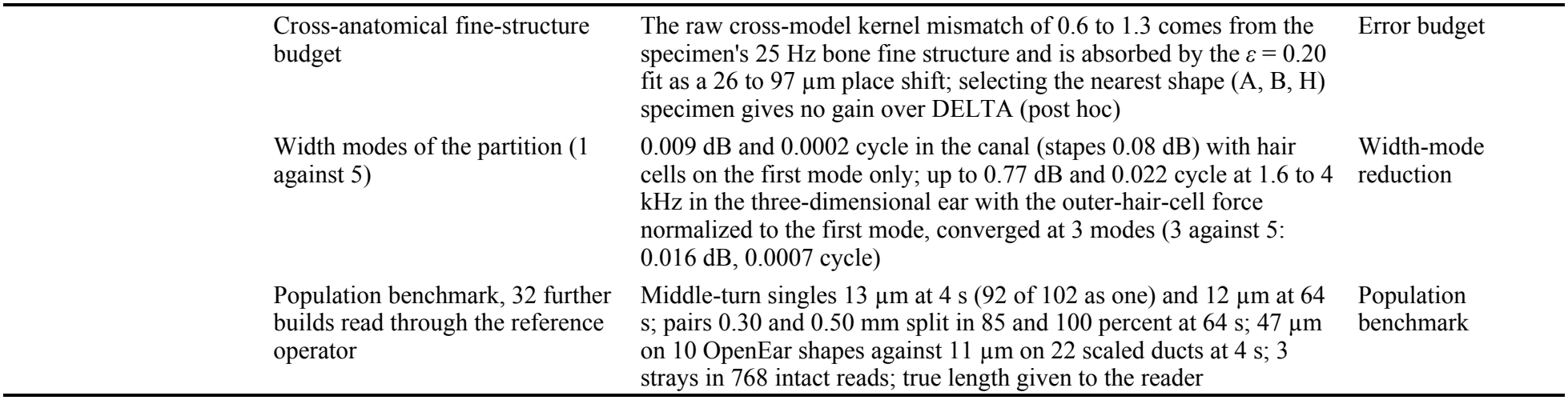
FDA 2023 computational credibility evidence matrix. CWT-Auris carries credibility evidence in Categories 1 to 3 and 5 to 8 of the FDA 2023 guidance on assessing the credibility of computational modeling and simulation in medical device submissions, and covers the three evidence groups the guidance recommends: code verification, calculation verification, and validation against human data. Prospective bench validation of the CWT probe and Category 4 form the protocol of the first-in-human feasibility study.

**Table S21.**
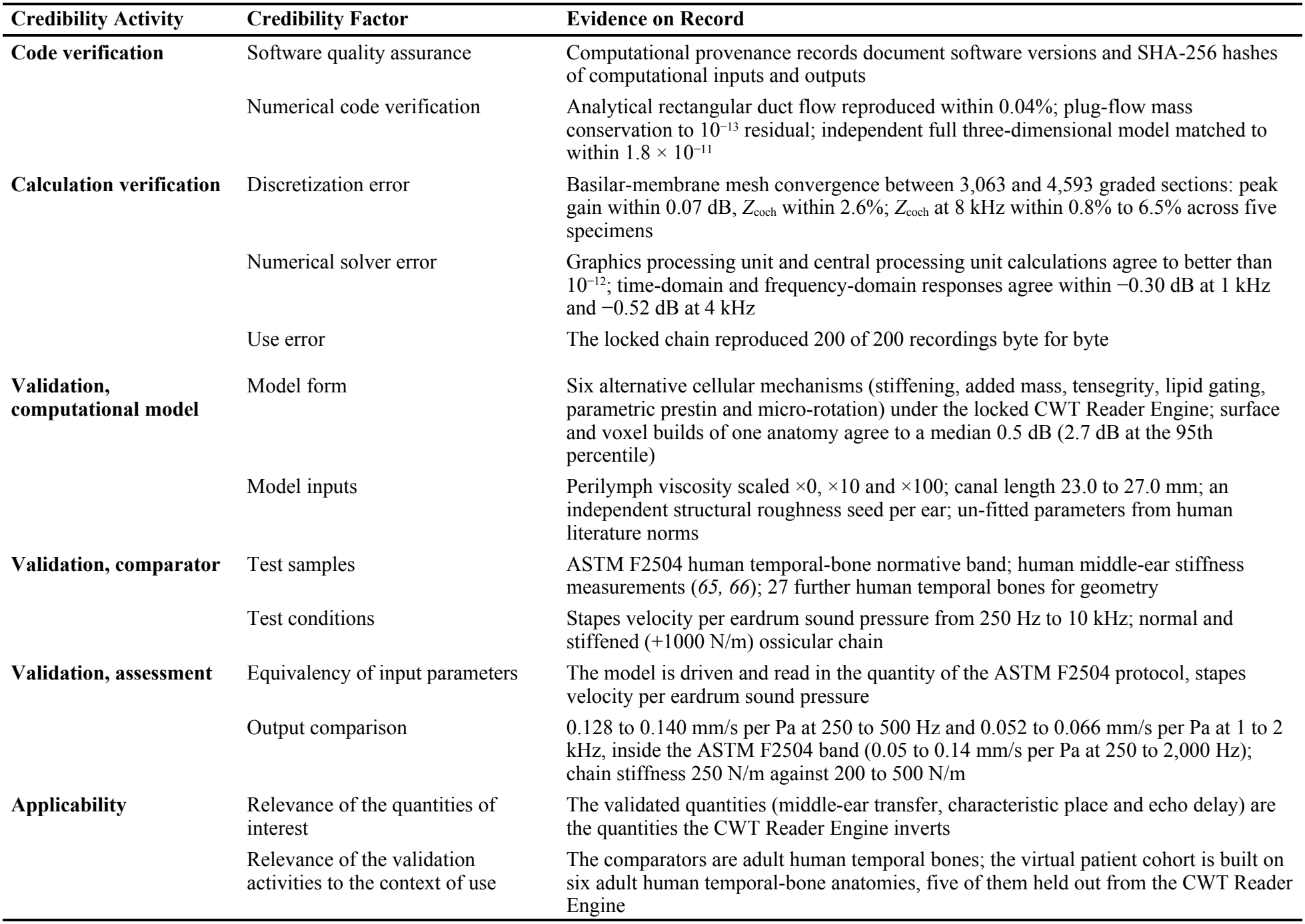
ASME V&V 40 credibility factors of CWT-Auris. Credibility factors of ASME V&V 40 (*59*) assessed for CWT-Auris in its context of use, the generation of the virtual patient cohort and its CWT probe recordings with sealed cellular ground truth. Model influence is high and decision consequence is low; model risk is medium.

**Table S22.**
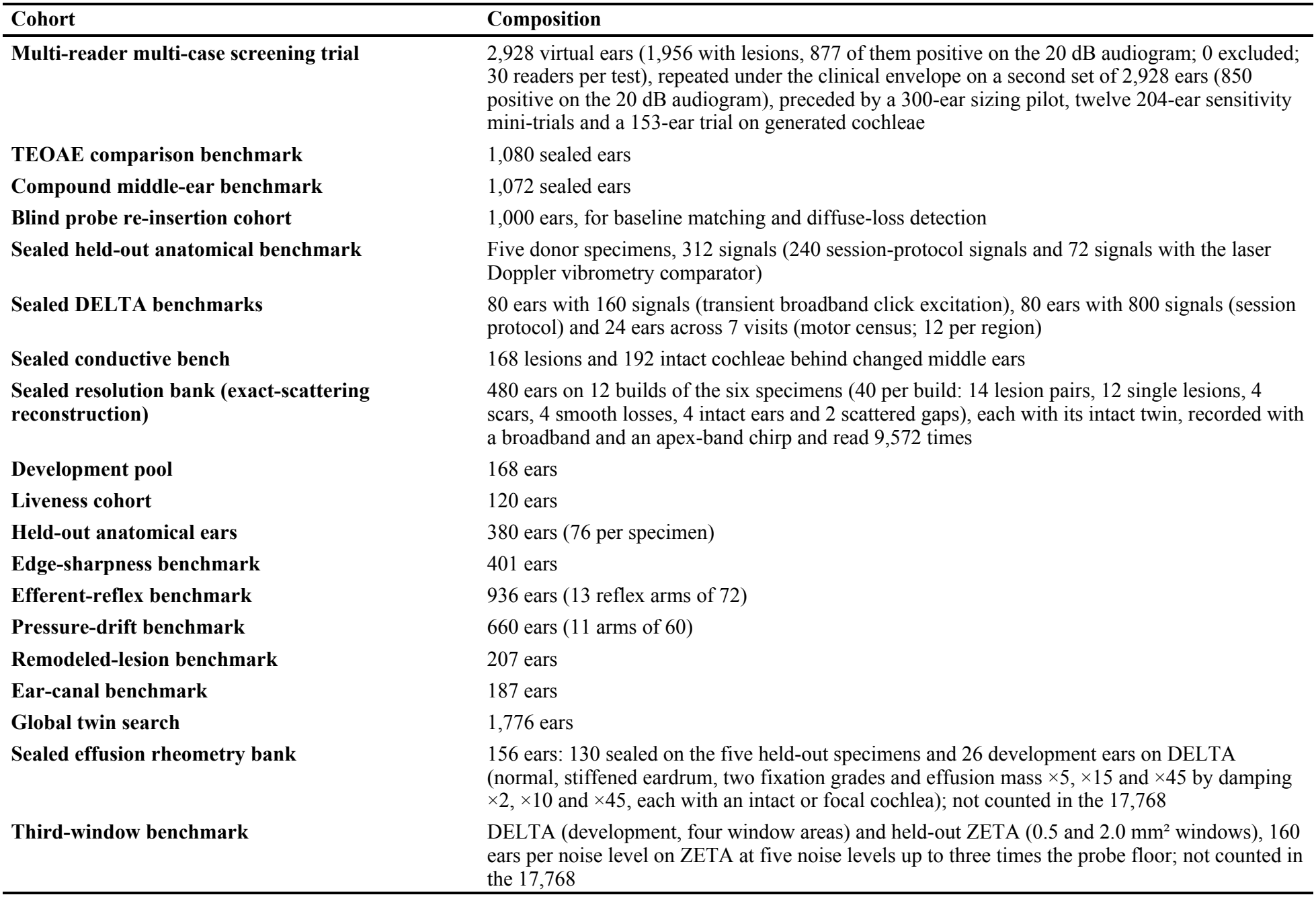
Virtual trial cohorts. In total, 17,768 virtual ears were generated and reconstructed, each a complete configuration of anatomy, lesion profile and recording condition. Each question was answered on its own cohort, generated and sealed separately, and every count in the text refers to one of these cohorts. The total of 17,768 comprises the development, pilot, sensitivity and benchmark cohorts itemized here; the spaceflight series (100 crew members and the 116 subjects with 2,320 sealed follow-up exams), the clinical-envelope dispatcher banks (bank C of 72 ears and bank D of 228 ears), the perturbation arms and the geometric cohorts are reported alongside as separately itemized series. TEOAE, transient-evoked otoacoustic emission.

**Table S23.**
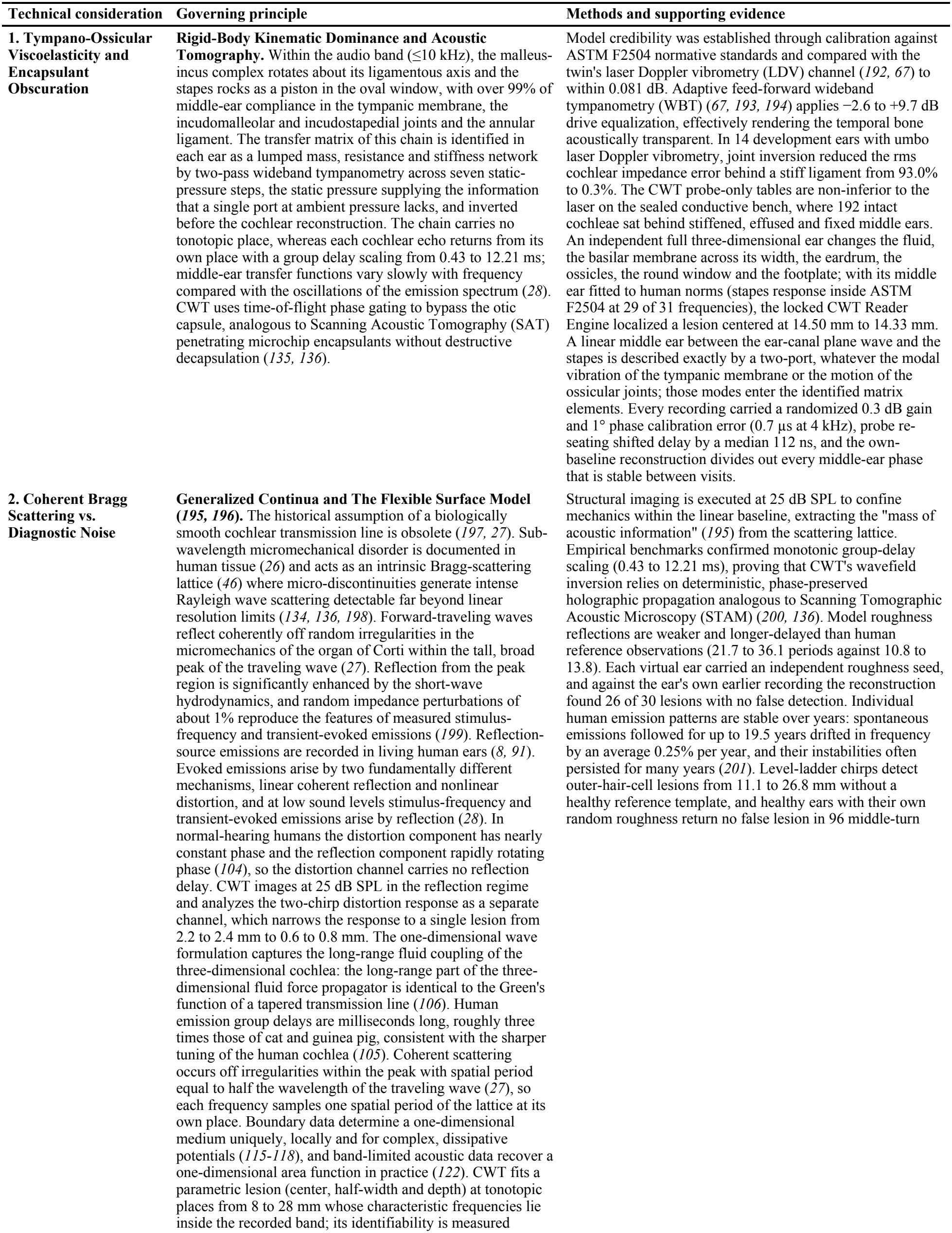
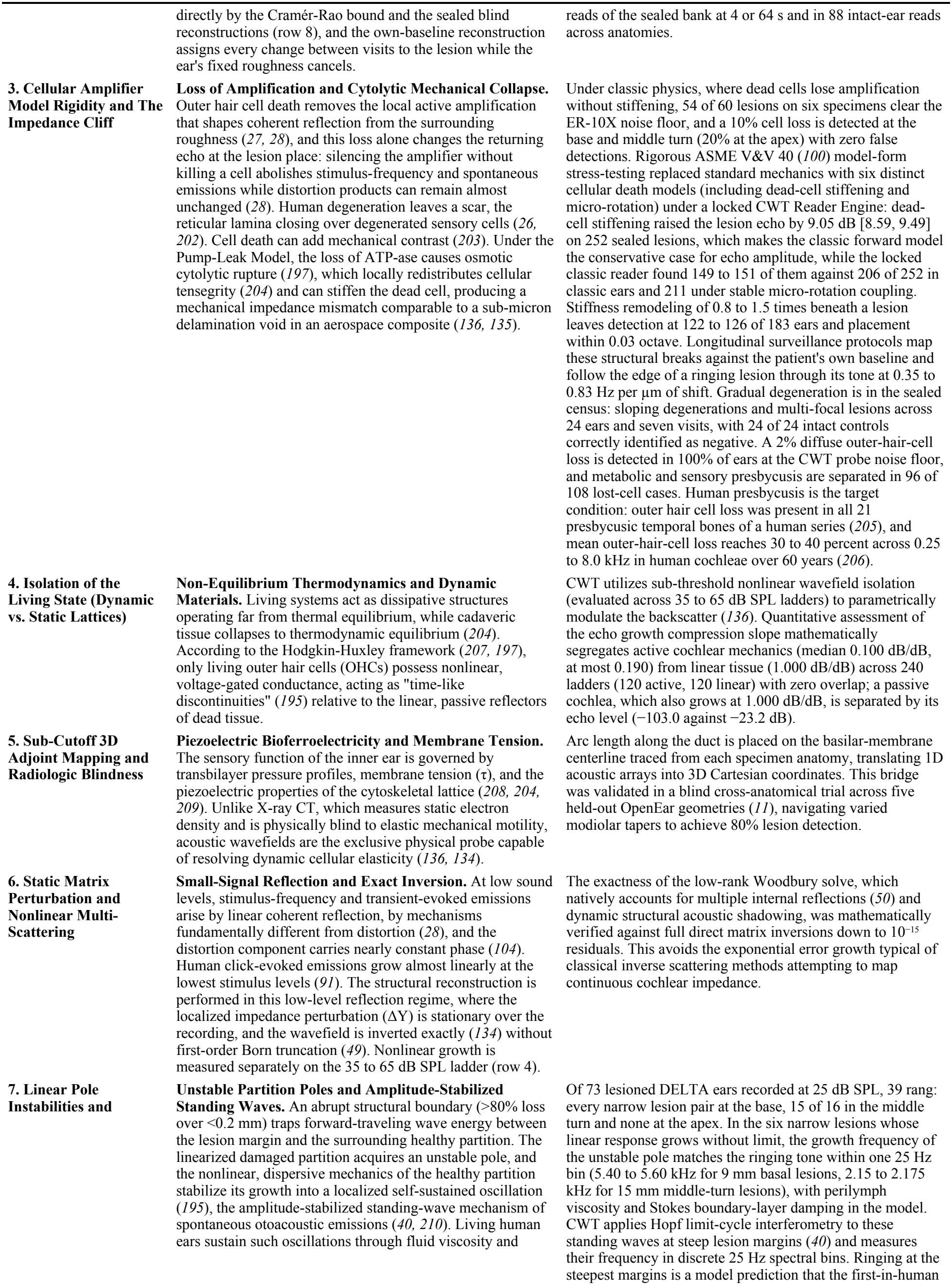
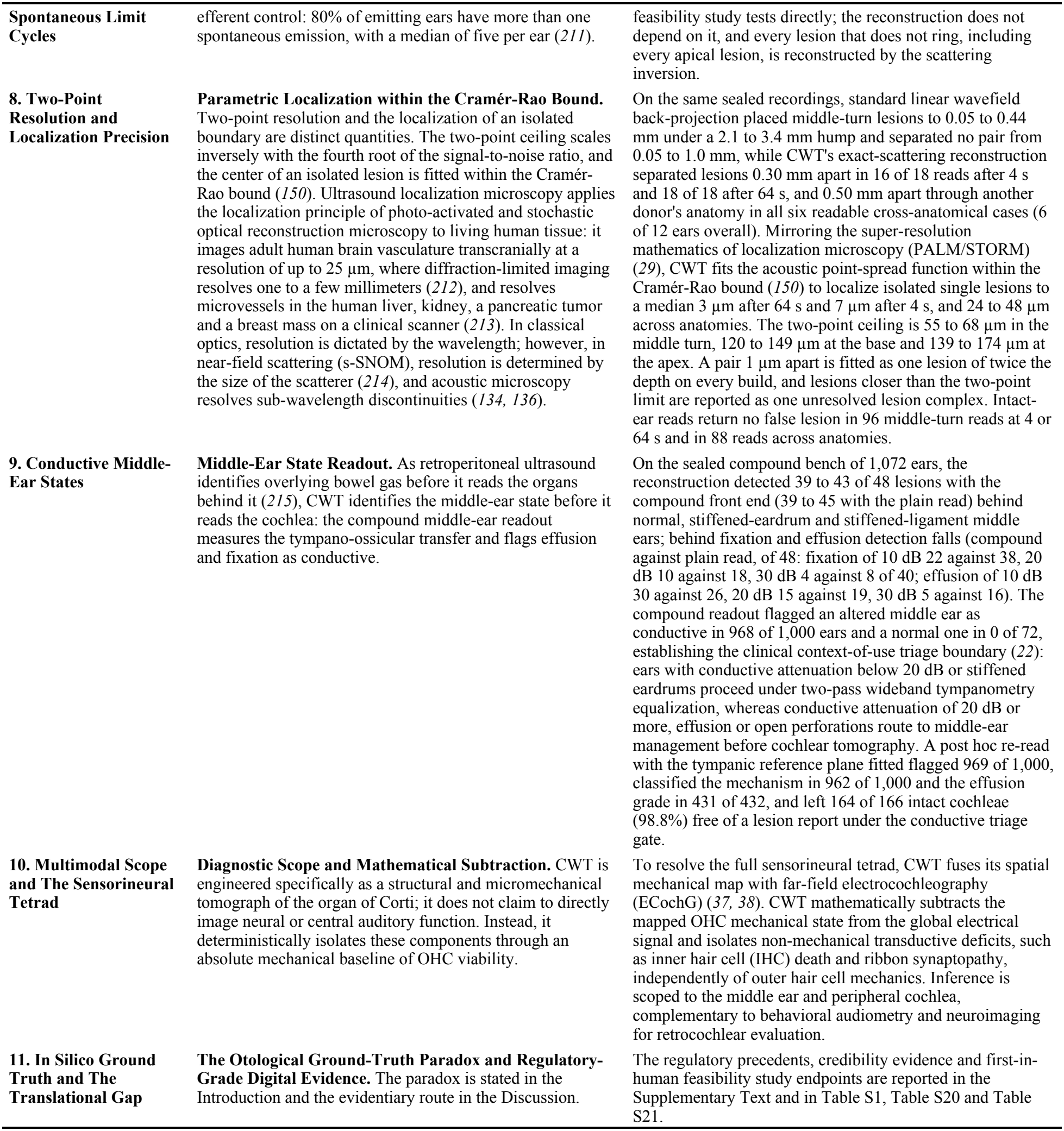
Biophysical and computational foundations of Cochlear Wavefield Tomography, technical risk reduction and model credibility assessment.

**Table S24.**
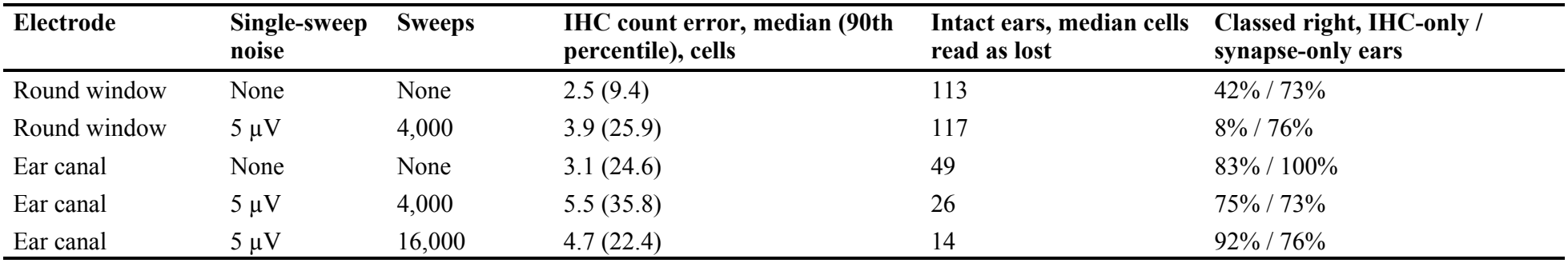
Inner-hair-cell census through round-window and ear-canal electrocochleography. DELTA’s patients read with the true OHC map and the electrode fitted to each ear; the ear-canal electrode sees the click action potential 20 dB below the round window. Single-sweep noise is in clinical microvolts referred to a stand-in 10 µV round-window click action potential, because the model’s ECochG is right in ratios (click SP/AP 0.22), not in absolute volts; the model’s nerve trace takes each channel’s rate against its own first sample, and click readings are taken 1 to 5 ms into the run. The registered hypothesis that IHC-only and synapse-only ears are each classed right in at least 80 percent at some count up to 4,000 sweeps was not supported: the two classes never reach 80 percent at the same count (69 and 84 percent at 2,000 sweeps, 75 and 73 percent at 4,000). The registered hypothesis that the ear canal needs at most 100 times the round window’s sweeps was supported: the canal reaches the round window’s 250-sweep median IHC error of 8.2 cells at 4,000 sweeps. The census rows carry an intact-ear baseline offset (113 to 117 cells at the round window, 49 and 26 at the ear canal) that lowers IHC-only classification to 8 percent at the round window under 5 µV noise; the fitted zone solver reads intact ears at a median 0 cells lost on DELTA development ears, and a per-place tone-burst reader finds 90 percent of 2 mm basal and 67 percent of middle-turn synapse-loss zones at 1,000 sweeps (R1.3). Across anatomies (GAMMA and ZETA patients read with DELTA as the model ear) the census specifies matched anatomy at both electrodes, since the unmatched projection gives median IHC errors of 28 to 102 cells. AP, action potential; ECochG, electrocochleography; IHC, inner hair cell; OHC, outer hair cell; SP, summating potential.

**Table S25.**
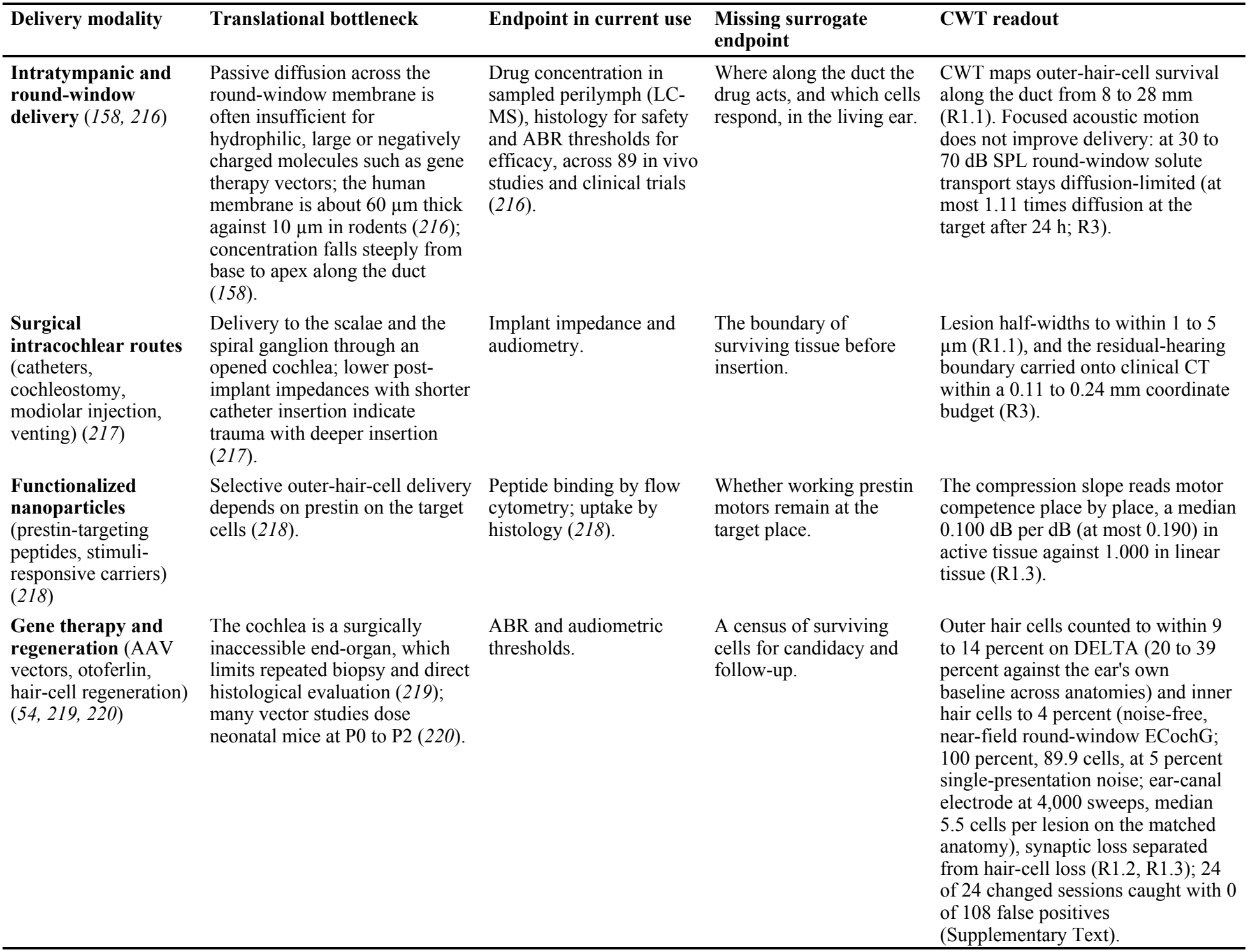
Current inner-ear drug and gene delivery modalities, comparative translational bottlenecks, qualifying surrogate endpoints, and CWT readouts. Bottlenecks and endpoints in current use are as reported in the cited reviews; CWT entries are results of this virtual clinical trial; solute transport under focused acoustic motion was computed with a one-dimensional advection-diffusion-clearance model driven by the computed basilar-membrane motion. AAV, adeno-associated virus; ABR, auditory brainstem response; ECochG, electrocochleography; LC-MS, liquid chromatography-mass spectrometry.

**Table S26.**
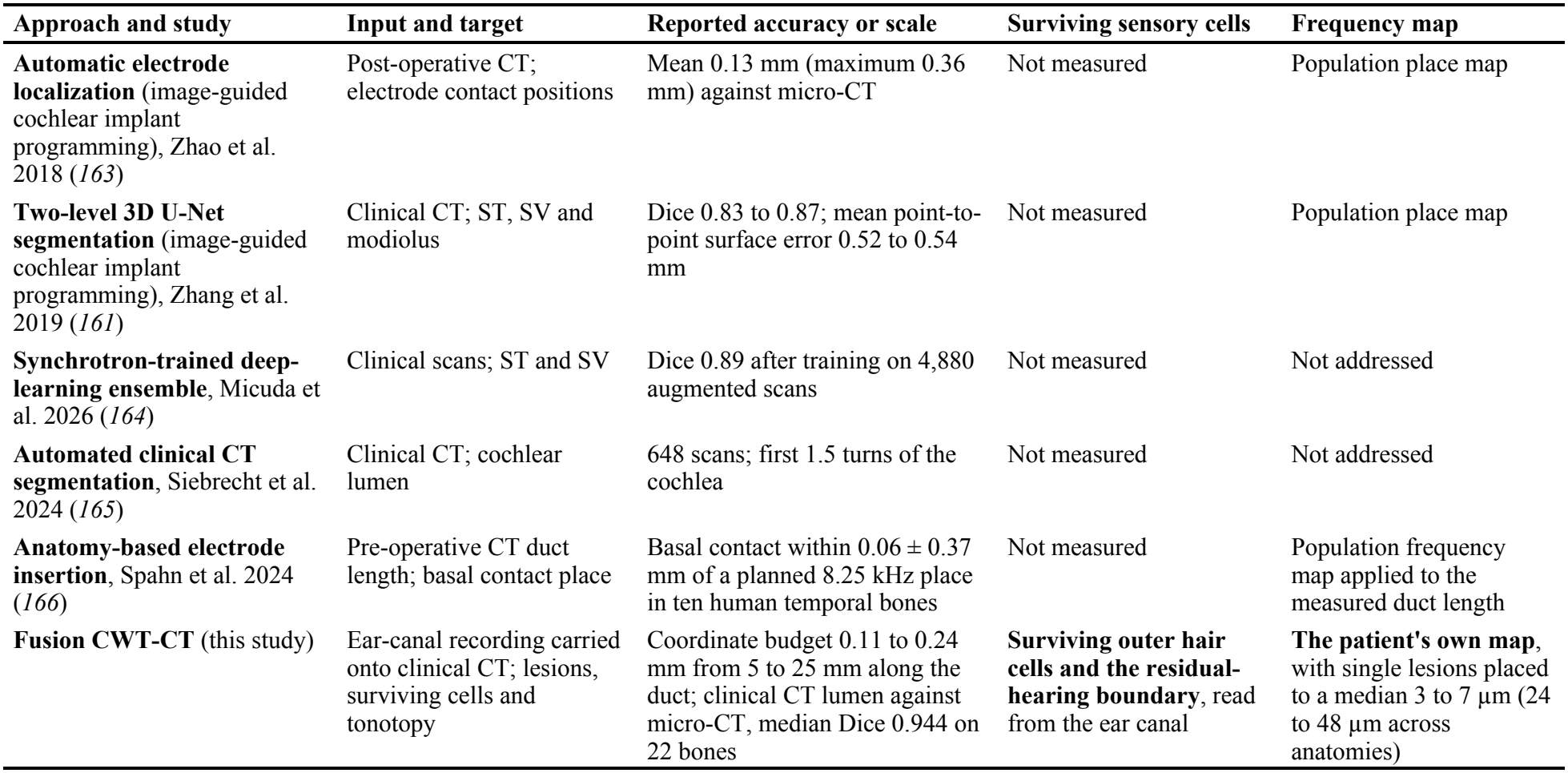
Image-guided cochlear implant planning compared with Fusion CWT-CT. CT-based cochlear implant planning pipelines, as reported in each study, compared with Fusion CWT-CT. Abbreviations: CT, computed tomography; ST, scala tympani; SV, scala vestibuli.

**Table S27.**
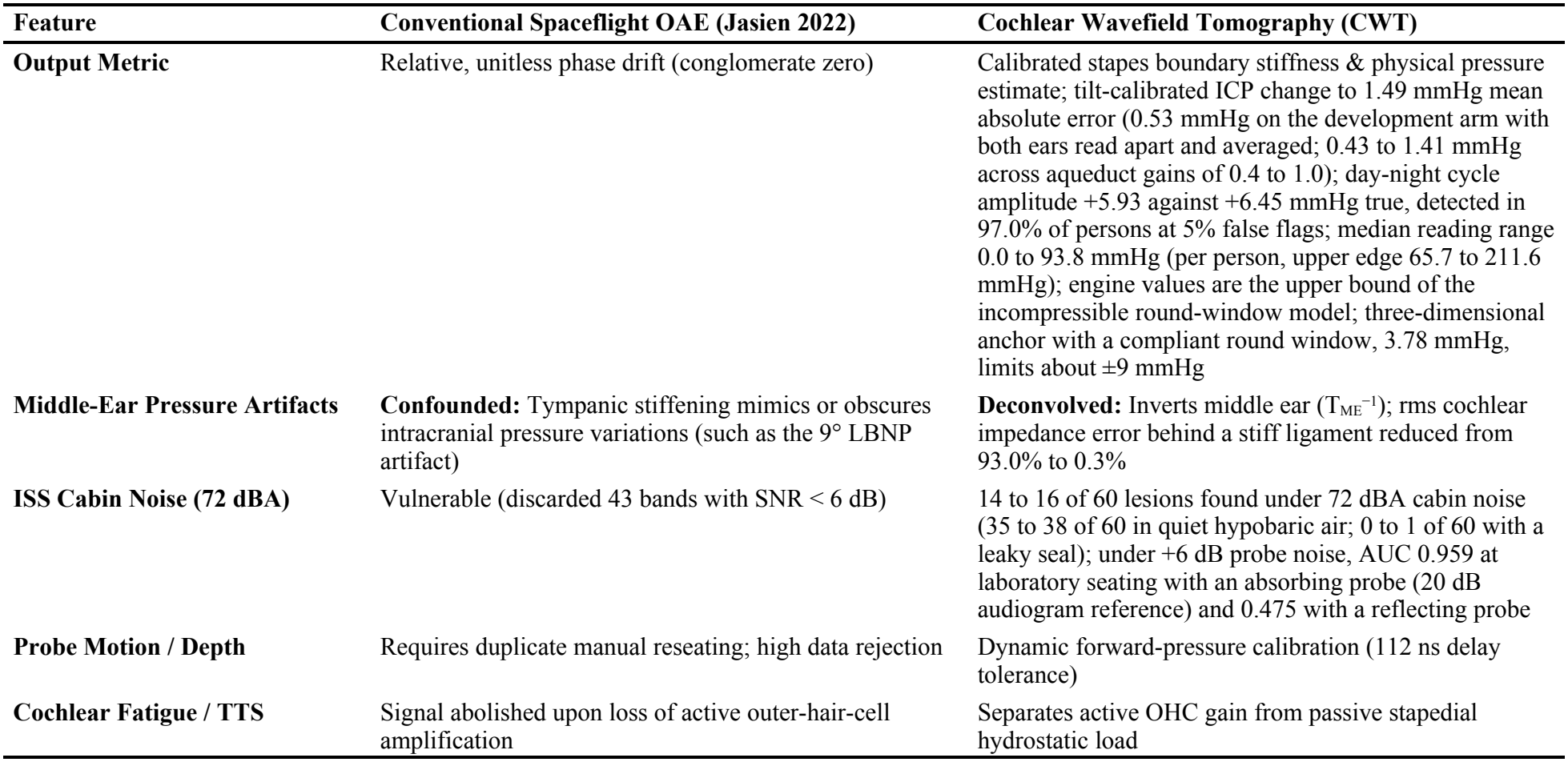
Spaceflight otoacoustic emission monitoring compared with Cochlear Wavefield Tomography.

## REFERENCES

1. D. Huang, E. A. Swanson, C. P. Lin, J. S. Schuman, W. G. Stinson, W. Chang, M. R. Hee, T. Flotte, K. Gregory, C. A. Puliafito, J. G. Fujimoto, Optical coherence tomography. Science 254, 1178–1181 (1991).

2. National Institute on Deafness and Other Communication Disorders, In vivo high-resolution imaging for inner ear visualization (R01 clinical trial optional), Notice of funding opportunity RFA-DC-25-005 (National Institutes of Health, 2025); https://grants.nih.gov/grants/guide/rfa-files/RFA-DC-25-005.html.

3. National Institute on Deafness and Other Communication Disorders, Visualizing the human inner ear, workshop summary (National Institutes of Health, Rockville, MD, 2019).

4. S. Batts, N. Pham, G. Tearney, K. M. Stankovic, The state of high-resolution imaging of the human inner ear: a look into the black box. Adv. Sci. 12, e00556 (2025).

5. K. Aphiwatthanasumet, K. Jethwa, P. Glover, G. O’Donoghue, D. Auer, P. Gowland, Morphology of the human inner ear and vestibulocochlear nerve assessed using 7 T MRI. MAGMA 38, 121–130 (2024).

6. T. Reichenbach, A. J. Hudspeth, The physics of hearing: fluid mechanics and the active process of the inner ear. Rep. Prog. Phys. 77, 076601 (2014).

7. H. Schulz-Hildebrandt, S. Spasic, F. Hou, K.-C. Ting, S. Batts, G. Tearney, K. M. Stankovic, Dynamic micro-optical coherence tomography enables structural and metabolic imaging of the mammalian cochlea. Front. Mol. Neurosci. 17, 1436837 (2024).

8. D. T. Kemp, Stimulated acoustic emissions from within the human auditory system. J. Acoust. Soc. Am. 64, 1386–1391 (1978).

9. F. Hrncirik, I. Roberts, I. Sevgili, C. Swords, M. Bance, Models of cochlea used in cochlear implant research: a review. Ann. Biomed. Eng. 51, 1390–1407 (2023).

10. S. T. Moore, T. Nakamura, J. Nie, A. J. Solivais, I. Aristizábal-Ramírez, Y. Ueda, M. Manikandan, V. S. Reddy, D. R. Romano, J. R. Hoffman, B. J. Perrin, R. F. Nelson, G. I. Frolenkov, S. M. Chuva de Sousa Lopes, E. Hashino, Generating high-fidelity cochlear organoids from human pluripotent stem cells. Cell Stem Cell 30, 950–961.e7 (2023).

11. D. Sieber, P. Erfurt, S. John, G. R. dos Santos, D. Schurzig, M. S. Sørensen, T. Lenarz, The OpenEar library of 3D models of the human temporal bone based on computed tomography and micro-slicing. Sci. Data 6, 180297 (2019).

12. L. A. Shepp, B. F. Logan, The Fourier reconstruction of a head section. IEEE Trans. Nucl. Sci. 21, 21–43 (1974).

13. A. Badano, C. G. Graff, A. Badal, D. Sharma, R. Zeng, F. W. Samuelson, S. J. Glick, K. J. Myers, Evaluation of digital breast tomosynthesis as replacement of full-field digital mammography using an in silico imaging trial. *JAMA Netw*. Open 1, e185474 (2018).

14. B. L. Wilkoff, T. Albert, M. Lazebnik, S. M. Park, J. Edmonson, B. Herberg, J. Golnitz, S. Wixon, J. Peltier, H. Yoon, S. Willey, Y. Safriel, Safe magnetic resonance imaging scanning of patients with cardiac rhythm devices: a role for computer modeling. Heart Rhythm 10, 1815–1821 (2013).

15. B. P. Kovatchev, M. Breton, C. Dalla Man, C. Cobelli, In silico preclinical trials: a proof of concept in closed-loop control of type 1 diabetes. J. Diabetes Sci. Technol. 3, 44–55 (2009).

16. C. Cobelli, B. Kovatchev, Developing the UVA/Padova type 1 diabetes simulator: modeling, validation, refinements, and utility. J. Diabetes Sci. Technol. 17, 1493–1505 (2023).

17. U.S. Food and Drug Administration, De Novo Classification Request for FFRCT v. 1.4, DEN130045: Decision Summary (FDA, granted 26 November 2014).

18. B. L. Nørgaard, J. Leipsic, S. Gaur, S. Seneviratne, B. S. Ko, H. Ito, J. M. Jensen, L. Mauri, B. De Bruyne, H. Bezerra, K. Osawa, M. Marwan, C. Naber, A. Erglis, S.-J. Park, E. H. Christiansen, A. Kaltoft, J. F. Lassen, H. E. Bøtker, S. Achenbach; NXT Trial Study Group, Diagnostic performance of noninvasive fractional flow reserve derived from coronary computed tomography angiography in suspected coronary artery disease: The NXT trial (Analysis of Coronary Blood Flow Using CT Angiography: Next Steps). J. Am. Coll. Cardiol. 63, 1145–1155 (2014).

19. J. Chrispin, A. Prakosa, E. Kholmovski, A. Kolandaivelu, A. Barcelon, K. N. Aronis, R. D. Berger, H. Calkins, N. Trayanova, Digital twin-guided ablation for ventricular tachycardia. N. Engl. J. Med. 394, 1345–1347 (2026).

20. A. Christ, W. Kainz, E. G. Hahn, K. Honegger, M. Zefferer, E. Neufeld, W. Rascher, R. Janka, W. Bautz, J. Chen, B. Kiefer, P. Schmitt, H.-P. Hollenbach, J. Shen, M. Oberle, D. Szczerba, A. Kam, J. W. Guag, N. Kuster, The Virtual Family: Development of surface-based anatomical models of two adults and two children for dosimetric simulations. Phys. Med. Biol. 55, N23–N38 (2010).

21. E. Neufeld, B. Lloyd, B. Schneider, W. Kainz, N. Kuster, Functionalized anatomical models for computational life sciences. Front. Physiol. 9, 1594 (2018).

22. U.S. Food and Drug Administration, Assessing the Credibility of Computational Modeling and Simulation in Medical Device Submissions: Guidance for Industry and Food and Drug Administration Staff (FDA, 17 November 2023; docket FDA-2021-D-0980).

23. J. J. Schaeper, P. Tafforeau, C. A. Kampshoff, C. Thomas, A. Meyer, C. Stadelmann, M. C. Liberman, T. Moser, T. Salditt, 3D imaging of the human temporal bone by X-ray phase-contrast tomography. npj Imaging 3, 21 (2025).

24. W. Wimmer, L. Anschuetz, S. Weder, F. Wagner, H. Delingette, M. Caversaccio, Human bony labyrinth: co-registered CT and micro-CT images, surface models and anatomical landmarks, version 1.0, Zenodo (2019); 10.5281/zenodo.3355272.

25. F. Bosia, V. F. Dal Poggetto, A. S. Gliozzi, G. Greco, M. Lott, M. Miniaci, F. Ongaro, M. Onorato, S. F. Seyyedizadeh, M. Tortello, N. M. Pugno, Optimized structures for vibration attenuation and sound control in nature: A review. Matter 5, 3311–3340 (2022).

26. R. Glueckert, K. Pfaller, A. Kinnefors, A. Schrott-Fischer, H. Rask- Andersen, High resolution scanning electron microscopy of the human organ of Corti. A study using freshly fixed surgical specimens. Hear. Res. 199, 40–56 (2005).

27. G. Zweig, C. A. Shera, The origin of periodicity in the spectrum of evoked otoacoustic emissions. J. Acoust. Soc. Am. 98, 2018–2047 (1995).

28. C. A. Shera, J. J. Guinan Jr, Evoked otoacoustic emissions arise by two fundamentally different mechanisms: A taxonomy for mammalian OAEs. J. Acoust. Soc. Am. 105, 782–798 (1999).

29. E. Betzig, G. H. Patterson, R. Sougrat, O. W. Lindwasser, S. Olenych, J. S. Bonifacino, M. W. Davidson, J. Lippincott-Schwartz, H. F. Hess, Imaging intracellular fluorescent proteins at nanometer resolution. Science 313, 1642–1645 (2006).

30. A. A. Spector, M. Ameen, R. A. Schmiedt, Modeling 3-D deformation of outer hair cells and their production of the active force in the cochlea. Biomech. Model. Mechanobiol. 1, 123–135 (2002).

31. L. Johnson Chacko, D. Wertjanz, C. Sergi, J. Dudas, N. Fischer, T. Eberharter, R. Hoermann, R. Glueckert, H. Fritsch, H. Rask- Andersen, A. Schrott-Fischer, S. Handschuh, Growth and cellular patterning during fetal human inner ear development studied by a correlative imaging approach. BMC Dev. Biol. 19, 11 (2019).

32. S. Mishra, T. Roy, S. Saini, Development of the hair cells of the human cochlea: A scanning electron microscopic study. J. Microsc. Ultrastruct. 11, 17–22 (2023).

33. E. Erixon, H. Högstorp, K. Wadin, H. Rask- Andersen, Variational anatomy of the human cochlea: implications for cochlear implantation. Otol. Neurotol. 30, 14–22 (2009).

34. J. Meng, S. Li, F. Zhang, Q. Li, Z. Qin, Cochlear size and shape variability and implications in cochlear implantation surgery. Otol. Neurotol. 37, 1307–1313 (2016).

35. O. Stakhovskaya, D. Sridhar, B. H. Bonham, P. A. Leake, Frequency map for the human cochlear spiral ganglion: implications for cochlear implants. J. Assoc. Res. Otolaryngol. 8, 220–233 (2007).

36. D. Sridhar, O. Stakhovskaya, P. A. Leake, A frequency-position function for the human cochlear spiral ganglion. Audiol. Neurootol. 11, 16–20 (2006).

37. A. Walia, M. A. Shew, J. Varghese, S. M. Lefler, A. Bhat, A. J. Ortmann, J. A. Herzog, C. A. Buchman, Electrocochleography-based tonotopic map: II. Frequency-to-place mismatch impacts speech perception outcomes in cochlear implant recipients. Ear Hear. 45, 1406–1417 (2024).

38. A. Walia, A. J. Ortmann, S. Lefler, T. A. Holden, S. V. Puram, J. A. Herzog, C. A. Buchman, Electrocochleography-based tonotopic map: I. Place coding of the human cochlea with hearing loss. Ear Hear. 46, 253–264 (2025).

39. E. Sagi, M. A. Svirsky, A level adjusted cochlear frequency-to-place map for estimating tonotopic frequency mismatch with a cochlear implant. Ear Hear. 46, 963–975 (2025).

40. C. A. Shera, Mammalian spontaneous otoacoustic emissions are amplitude-stabilized cochlear standing waves. J. Acoust. Soc. Am. 114, 244–262 (2003).

41. M. P. Gorga, S. T. Neely, B. Ohlrich, B. Hoover, J. Redner, J. Peters, From laboratory to clinic: A large scale study of distortion product otoacoustic emissions in ears with normal hearing and ears with hearing loss. Ear Hear. 18, 440–455 (1997).

42. J. T. Cheng, A. A. Aarnisalo, E. Harrington, M. S. Hernandez-Montes, C. Furlong, S. N. Merchant, J. J. Rosowski, Motion of the surface of the human tympanic membrane measured with stroboscopic holography. Hear. Res. 263, 66–77 (2010).

43. J. T. Cheng, M. Hamade, S. N. Merchant, J. J. Rosowski, E. Harrington, C. Furlong, Wave motion on the surface of the human tympanic membrane: Holographic measurement and modeling analysis. J. Acoust. Soc. Am. 133, 918–937 (2013).

44. E. G. Wever, M. Lawrence, Physiological Acoustics (Princeton Univ. Press, Princeton, NJ, 1954).

45. S. N. Merchant, J. J. Rosowski, in Glasscock-Shambaugh Surgery of the Ear, M. E. Glasscock, A. J. Gulya, Eds. (BC Decker, Hamilton, ON, ed. 5, 2003), pp. 59–82.

46. H. W. Strube, Evoked otoacoustic emissions as cochlear Bragg reflections. Hear. Res. 38, 35–46 (1989).

47. P. C. Lauterbur, Image formation by induced local interactions: Examples employing nuclear magnetic resonance. Nature 242, 190–191 (1973).

48. W. Dong, E. S. Olson, Local cochlear damage reduces local nonlinearity and decreases generator-type cochlear emissions while increasing reflector-type emissions. J. Acoust. Soc. Am. 127, 1422–1431 (2010).

49. A. Tarantola, Inversion of seismic reflection data in the acoustic approximation. Geophysics 49, 1259–1266 (1984).

50. P. C. Waterman, R. Truell, Multiple scattering of waves. J. Math. Phys. 2, 512–537 (1961).

51. C. A. Shera, Mechanisms of mammalian otoacoustic emission and their implications for the clinical utility of otoacoustic emissions. Ear Hear. 25, 86–97 (2004).

52. J. Ashmore, Cochlear outer hair cell motility. Physiol. Rev. 88, 173–210 (2008).

53. H. Locher, J. H. Frijns, L. van Iperen, J. C. de Groot, M. A. Huisman, S. M. Chuva de Sousa Lopes, Neurosensory development and cell fate determination in the human cochlea. Neural Dev. 8, 20 (2013).

54. J. Lv, H. Wang, X. Cheng, Y. Chen, D. Wang, L. Zhang, Q. Cao, H. Tang, S. Hu, K. Gao, M. Xun, J. Wang, Z. Wang, B. Zhu, C. Cui, Z. Gao, L. Guo, S. Yu, L. Jiang, Y. Yin, J. Zhang, B. Chen, W. Wang, R. Chai, Z.-Y. Chen, H. Li, Y. Shu, AAV1-hOTOF gene therapy for autosomal recessive deafness 9: a single-arm trial. Lancet 403, 2317–2325 (2024).

55. D. D. Greenwood, A cochlear frequency-position function for several species, 29 years later. J. Acoust. Soc. Am. 87, 2592–2605 (1990).

56. M. Fink, Time reversal of ultrasonic fields. I. Basic principles. IEEE Trans. Ultrason. Ferroelectr. Freq. Control 39, 555–566 (1992).

57. S. M. Zekavat, S. D. Jorshery, F. G. Rauscher, K. Horn, S. Sekimitsu, S. Koyama, T. T. Nguyen, M. C. Costanzo, D. Jang, N. P. Burtt, A. Kühnapfel, Y. Shweikh, Y. Ye, V. Raghu, H. Zhao, M. Ghassemi, T. Elze, A. V. Segrè, J. L. Wiggs, L. Del Priore, M. Scholz, J. C. Wang, P. Natarajan, N. Zebardast, Phenome- and genome-wide analyses of retinal optical coherence tomography images identify links between ocular and systemic health. Sci. Transl. Med. 16, eadg4517 (2024).

58. P. Bhagirath, A. Porta-Sanchez, I. Roca-Luque, J. Chrispin, A. Prakosa, N. Trayanova, More on digital twin-guided ablation for ventricular tachycardia. N. Engl. J. Med. 395, 415–416 (2026).

59. American Society of Mechanical Engineers, Assessing Credibility of Computational Modeling through Verification and Validation: Application to Medical Devices (ASME V&V 40-2018, ASME, 2018).

60. M. Viceconti, L. Emili, Eds., Toward Good Simulation Practice: Best Practices for the Use of Computational Modelling and Simulation in the Regulatory Process of Biomedical Products (Springer, Cham, 2024).

61. J. F. Cohen, D. A. Korevaar, D. G. Altman, D. E. Bruns, C. A. Gatsonis, L. Hooft, L. Irwig, D. Levine, J. B. Reitsma, H. C. W. de Vet, P. M. M. Bossuyt, STARD 2015 guidelines for reporting diagnostic accuracy studies: explanation and elaboration. BMJ Open 6, e012799 (2016).

62. S. Verhulst, A. Altoè, V. Vasilkov, Computational modeling of the human auditory periphery: Auditory-nerve responses, evoked potentials and hearing loss. Hear. Res. 360, 55–75 (2018).

63. I. C. Bruce, Y. Erfani, M. S. A. Zilany, A phenomenological model of the synapse between the inner hair cell and auditory nerve: Implications of limited neurotransmitter release sites. Hear. Res. 360, 40–54 (2018).

64. A. Osses Vecchi, S. Verhulst, Calibration and reference simulations for the auditory periphery model of Verhulst et al. 2018 version 1.2. arXiv:1912.10026 [eess.AS] (2019).

65. I. Dobrev, J. H. Sim, B. Aqtashi, A. M. Huber, T. Linder, C. Röösli, Effects of middle ear quasi-static stiffness on sound transmission quantified by a novel 3-axis optical force sensor. Hear. Res. 357, 1–9 (2018).

66. M. Kwacz, Z. Rymuza, M. Michałowski, J. Wysocki, Elastic properties of the annular ligament of the human stapes: AFM measurement. J. Assoc. Res. Otolaryngol. 16, 433–446 (2015).

67. J. J. Rosowski, H. H. Nakajima, M. A. Hamade, L. Mahfoud, G. R. Merchant, C. F. Halpin, S. N. Merchant, Ear-canal reflectance, umbo velocity, and tympanometry in normal-hearing adults. Ear Hear. 33, 19–34 (2012).

68. J. J. Rosowski, W. Chien, M. E. Ravicz, S. N. Merchant, Testing a method for quantifying the output of implantable middle ear hearing devices. Audiol. Neurootol. 12, 265–276 (2007).

69. C. Faivre-Finn, C. Baker, C. Dempsey, J. Fisher, A. F. Frangi, A. Gosling, C. Hiley, M. Lowe, T. Marchant, A. McWilliam, G. Price, R. Rieu, M. van Herk, E. Vasquez Osorio, D. Woolf, M. Aznar, The concept of virtual clinical trials: a game changer in radiation oncology research? Radiother. Oncol. 214, 111264 (2026).

70. W. W. Clark, D. O. Kim, P. M. Zurek, B. A. Bohne, Spontaneous otoacoustic emissions in chinchilla ear canals: Correlation with histopathology and suppression by external tones. Hear. Res. 16, 299–314 (1984).

71. O. Tichacek, P. Mistrík, P. Jungwirth, From the outer ear to the nerve: A complete computer model of the peripheral auditory system. Hear. Res. 440, 108900 (2023).

72. D. Baby, A. Van Den Broucke, S. Verhulst, A convolutional neural-network model of human cochlear mechanics and filter tuning for real-time applications. *Nat*. Mach. Intell. 3, 134–143 (2021).

73. T. Adibi, S. E. Razavi, S. F. Ahmed, R. Ruhi, M. D. Firdi, H. Alotaibi, High-fidelity 3D modeling of tonotopic responses in the human cochlea via acoustic-fluid-structure interaction. Results Eng. 28, 108173 (2025).

74. M. A. Brown, X. D. Ji, R. Z. Gan, 3D finite element modeling of blast wave transmission from the external ear to cochlea. Ann. Biomed. Eng. 49, 757–768 (2021).

75. J. J. Bradshaw, M. A. Brown, S. Jiang, R. Z. Gan, 3D finite element model of human ear with 3-chamber spiral cochlea for blast wave transmission from the ear canal to cochlea. Ann. Biomed. Eng. 51, 1106–1118 (2023).

76. J. J. Bradshaw, M. A. Brown, Y. Jiang, R. Z. Gan, 3D computational modeling of blast transmission through the fluid-filled cochlea and hair cells. Ann. Biomed. Eng. 53, 718–730 (2025).

77. S. Jiang, J. Bradshaw, K. Sharma, R. Z. Gan, Multiscale finite element modeling of human ear for acoustic wave transmission into cochlea and hair cells fatigue failure. J. Biomech. Eng. 147, 041002 (2025).

78. J. Liang, J. Wang, M. Wang, W. Yao, Pathogenic mechanism analysis of cochlear key structural lesion and phonosensitive hearing loss. Biomech. Model. Mechanobiol. 23, 87–101 (2024).

79. A. Lareida, F. Beckmann, A. Schrott-Fischer, R. Glueckert, W. Freysinger, B. Müller, High-resolution X-ray tomography of the human inner ear: Synchrotron radiation-based study of nerve fibre bundles, membranes and ganglion cells. J. Microsc. 234, 95–102 (2009).

80. M. Elfarnawany, S. R. Alam, S. A. Rohani, N. Zhu, S. K. Agrawal, H. M. Ladak, Micro-CT versus synchrotron radiation phase contrast imaging of human cochlea. J. Microsc. 265, 349–357 (2017).

81. J. S. Iyer, N. Zhu, S. Gasilov, H. M. Ladak, S. K. Agrawal, K. M. Stankovic, Visualizing the 3D cytoarchitecture of the human cochlea in an intact temporal bone using synchrotron radiation phase contrast imaging. Biomed. Opt. Express 9, 3757–3767 (2018).

82. H. Li, L. Helpard, J. Ekeroot, S. A. Rohani, N. Zhu, H. Rask- Andersen, H. M. Ladak, S. Agrawal, Three-dimensional tonotopic mapping of the human cochlea based on synchrotron radiation phase-contrast imaging. Sci. Rep. 11, 4437 (2021).

83. R. W. Koch, M. Elfarnawany, N. Zhu, H. M. Ladak, S. K. Agrawal, Evaluation of cochlear duct length computations using synchrotron radiation phase-contrast imaging. Otol. Neurotol. 38, e92–e99 (2017).

84. S. J. Elliott, E. M. Ku, B. Lineton, A state space model for cochlear mechanics. J. Acoust. Soc. Am. 122, 2759–2771 (2007).

85. S. J. Elliott, E. M. Ku, B. Lineton, Erratum: “A state space model for cochlear mechanics” [J. Acoust. Soc. Am. 122(5), 2759-2771 (2007)]. J. Acoust. Soc. Am. 130, 3158 (2011).

86. G. Zweig, Finding the impedance of the organ of Corti. J. Acoust. Soc. Am. 89, 1229–1254 (1991).

87. E. de Boer, A. L. Nuttall, The mechanical waveform of the basilar membrane. IV. Tone and noise stimuli. J. Acoust. Soc. Am. 111, 979–989 (2002).

88. G. Ni, S. J. Elliott, M. Ayat, P. D. Teal, Modelling cochlear mechanics. BioMed Res. Int. 2014, 150637 (2014).

89. Y. Igarashi, T. Ishii, Embryonic development of the human organ of Corti: Electron microscopic study. Int. J. Pediatr. Otorhinolaryngol. 2, 51–62 (1980).

90. C. A. Taylor, T. A. Fonte, J. K. Min, Computational fluid dynamics applied to cardiac computed tomography for noninvasive quantification of fractional flow reserve: Scientific basis. J. Am. Coll. Cardiol. 61, 2233–2241 (2013).

91. R. Kalluri, C. A. Shera, Near equivalence of human click-evoked and stimulus-frequency otoacoustic emissions. J. Acoust. Soc. Am. 121, 2097–2110 (2007).

92. A. S. Momi, M. C. Abbott, J. Rubinfien, B. B. Machta, I. R. Graf, Hair cells in the cochlea must tune resonant modes to the edge of instability without destabilizing collective modes. PRX Life 3, 013001 (2025).

93. V. M. Eguíluz, M. Ospeck, Y. Choe, A. J. Hudspeth, M. O. Magnasco, Essential nonlinearities in hearing. Phys. Rev. Lett. 84, 5232–5235 (2000).

94. J. J. Guinan Jr, B. C. Backus, W. Lilaonitkul, V. Aharonson, Medial olivocochlear efferent reflex in humans: Otoacoustic emission (OAE) measurement issues and the advantages of stimulus frequency OAEs. J. Assoc. Res. Otolaryngol. 4, 521–540 (2003).

95. R.-E. Plessix, A review of the adjoint-state method for computing the gradient of a functional with geophysical applications. Geophys. J. Int. 167, 495–503 (2006).

96. K.-M. Lim, C. R. Steele, A three-dimensional nonlinear active cochlear model analyzed by the WKB-numeric method. Hear. Res. 170, 190–205 (2002).

97. M. Shahram, P. Milanfar, Imaging below the diffraction limit: a statistical analysis. IEEE Trans. Image Process. 13, 677–689 (2004).

98. U.S. Food and Drug Administration, Reporting of Computational Modeling Studies in Medical Device Submissions: Guidance for Industry and Food and Drug Administration Staff (FDA, 21 September 2016).

99. B. Stott, P. Afshari, J. Bischoff, J. Clin, A. Francois-Saint-Cyr, M. Goodin, S. Herrmann, X. Liu, M. Driscoll, A critical comparison of comparators used to demonstrate credibility of physics-based numerical spine models. Ann. Biomed. Eng. 51, 150–162 (2022).

100. T. M. Morrison, P. Hariharan, C. M. Funkhouser, P. Afshari, M. Goodin, M. Horner, Assessing computational model credibility using a risk-based framework: application to hemolysis in centrifugal blood pumps. ASAIO J. 65, 349–360 (2019).

101. S. Nagaraja, G. Loughran, A. P. Baumann, K. Kartikeya, M. Horner, Establishing finite element model credibility of a pedicle screw system under compression-bending: an end-to-end example of the ASME V&V 40 standard. Methods 225, 74-88 (2024).

102. M. Viceconti, F. Pappalardo, B. Rodriguez, M. Horner, J. Bischoff, F. Musuamba Tshinanu, In silico trials: Verification, validation and uncertainty quantification of predictive models used in the regulatory evaluation of biomedical products. Methods 185, 120-127 (2021).

103. E. Passini, O. J. Britton, H. R. Lu, J. Rohrbacher, A. N. Hermans, D. J. Gallacher, R. J. H. Greig, A. Bueno-Orovio, B. Rodriguez, Human in silico drug trials demonstrate higher accuracy than animal models in predicting clinical pro-arrhythmic cardiotoxicity. Front. Physiol. 8, 668 (2017).

104. R. Kalluri, C. A. Shera, Distortion-product source unmixing: a test of the two-mechanism model for DPOAE generation. J. Acoust. Soc. Am. 109, 622-637 (2001).

105. C. A. Shera, J. J. Guinan Jr, Stimulus-frequency-emission group delay: A test of coherent reflection filtering and a window on cochlear tuning. J. Acoust. Soc. Am. 113, 2762-2772 (2003).

106. C. A. Shera, A. Tubis, C. L. Talmadge, Do forward- and backward-traveling waves occur within the cochlea? Countering the critique of Nobili et al. J. Assoc. Res. Otolaryngol. 5, 349-359 (2004).

107. J. Gew, Y. F. Hyder, O. Grech, T. Brunstetter, W. Tarver, S. S. Mason, C. R. Gibson, J. D. Polk, V. S. Schneider, M. van Baalen, J. L. Mitchell, A. Yiangou, S. P. Mollan, A. J. Sinclair, Spaceflight-associated neuro-ocular syndrome (SANS): expert consensus on diagnosis and management. Eye 40, 1794-1805 (2026).

108. L. Sala, C. Prud'homme, G. Guidoboni, M. Szopos, A. Harris, The ocular mathematical virtual simulator: a validated multiscale model for hemodynamics and biomechanics in the human eye. Int. J. Numer. Method. Biomed. Eng. 40, e3791 (2024).

109. J. V. Jasien, S. S. Laurie, S. M. C. Lee, D. S. Martin, D. T. Kemp, D. J. Ebert, R. Ploutz-Snyder, K. Marshall-Goebel, I. V. Alferova, A. Sargsyan, R. W. Danielson, A. R. Hargens, S. A. Dulchavsky, M. B. Stenger, B. R. Macias, Noninvasive indicators of intracranial pressure before, during, and after long-duration spaceflight. J. Appl. Physiol. 133, 721-731 (2022).

110. S. S. Jang, C. Malhotra, S. McInturff, S. Batts, K. M. Stankovic, High resolution, contrast-enhanced X-ray microscopy of the ex vivo human cochlea: technical feasibility and biometric case analysis. Front. Neurosci. 20, 1838204 (2026)

111. S. S. Jang, S. E. Torres, S. Batts, K. M. Stankovic, Refined circular autopsy saw design and standardized technique for postmortem human temporal bone procurement and perilymph collection. Front. Neurosci. 20, 1893053 (2026).

112. H. Koyama, A. Kashio, K. Kondo, Deep multimodal fusion of temporal bone CT and clinical variables for hearing outcomes after cholesteatoma surgery. npj Digit. Med. (2026).

113. H. Zhang, W. Liu, J. Tang, C. Zhao, B. Gao, L. Wu, G. Wang, Y. Yuan, D. Kang, H. Shao, P. Dai, An in situ non-contact 3D microscopic measurement system for temporal bone anatomy based on stereo imaging. Sci. Rep. 16, 27768 (2026).

114. H. Li, S. Agrawal, N. Zhu, D. I. Cacciabue, M. N. Rivolta, D. E. H. Hartley, D. Jiang, H. M. Ladak, G. M. O’Donoghue, H. Rask- Andersen, A novel therapeutic pathway to the human cochlear nerve. Sci. Rep. 14, 26795 (2024).

115. G. Borg, Eine Umkehrung der Sturm-Liouvilleschen Eigenwertaufgabe: Bestimmung der Differentialgleichung durch die Eigenwerte. Acta Math. 78, 1–96 (1946).

116. I. M. Gel’fand, B. M. Levitan, On the determination of a differential equation from its spectral function. Am. Math. Soc. Transl. Ser. 2 1, 253–304 (1955).

117. F. Gesztesy, B. Simon, On local Borg-Marchenko uniqueness results. Commun. Math. Phys. 211, 273–287 (2000).

118. B. M. Brown, R. A. Peacock, R. Weikard, A local Borg-Marchenko theorem for complex potentials. J. Comput. Appl. Math. 148, 115–131 (2002).

119. J. A. Ware, K. Aki, Continuous and discrete inverse-scattering problems in a stratified elastic medium. I. Plane waves at normal incidence. J. Acoust. Soc. Am. 45, 911–921 (1969).

120. J. F. Claerbout, Toward a unified theory of reflector mapping. Geophysics 36, 467–481 (1971).

121. J. Virieux, S. Operto, An overview of full-waveform inversion in exploration geophysics. Geophysics 74, WCC1–WCC26 (2009).

122. M. M. Sondhi, J. R. Resnick, The inverse problem for the vocal tract: Numerical methods, acoustical experiments, and speech synthesis. J. Acoust. Soc. Am. 73, 985–1002 (1983).

123. A. M. Dziewonski, J. H. Woodhouse, Global images of the Earth’s interior. Science 236, 37–48 (1987).

124. L. A. Gallardo, M. A. Meju, Characterization of heterogeneous near-surface materials by joint 2D inversion of dc resistivity and seismic data. Geophys. Res. Lett. 30, 1658 (2003).

125. M. Moorkamp, B. Heincke, M. Jegen, A. W. Roberts, R. W. Hobbs, A framework for 3-D joint inversion of MT, gravity and seismic refraction data. Geophys. J. Int. 184, 477–493 (2011).

126. T. L. Duvall Jr, S. M. Jefferies, J. W. Harvey, M. A. Pomerantz, Time-distance helioseismology. Nature 362, 430–432 (1993).

127. A. G. Kosovichev, Tomographic imaging of the Sun’s interior. Astrophys. J. 461, L55–L57 (1996).

128. C. Lindsey, D. C. Braun, Seismic images of the far side of the Sun. Science 287, 1799–1801 (2000).

129. L. Gizon, A. C. Birch, Local helioseismology. Living Rev. Sol. Phys. 2, 6 (2005).

130. C. Aerts, Probing the interior physics of stars through asteroseismology. Rev. Mod. Phys. 93, 015001 (2021).

131. M. Mitra, S. Gopalakrishnan, Guided wave based structural health monitoring: A review. Smart Mater. Struct. 25, 053001 (2016).

132. B. T. Khuri-Yakub, G. S. Kino, A. G. Evans, Acoustic surface wave measurements of surface cracks in ceramics. J. Am. Ceram. Soc. 63, 65–71 (1980).

133. R. A. Lemons, C. F. Quate, Acoustic microscope, scanning version. Appl. Phys. Lett. 24, 163–165 (1974).

134. A. Briggs, O. Kolosov, Acoustic Microscopy (Oxford Univ. Press, Oxford, ed. 2, 2009), pp. 123, 160, 275, 290-292.

135. S. Oberhoff, K. Goetz, K. Trojan, M. Zoeller, J. Glueck, Application of high frequency scanning acoustic microscopy for the failure analysis and reliability assessment of MEMS sensors. Microelectron. Reliab. 64, 656–659 (2016).

136. R. G. Maev, Acoustic Microscopy: Fundamentals and Applications (Wiley-VCH, Weinheim, 2008), pp. 1–2, 18, 87, 93, 134, 187.

137. U. Rabe, W. Arnold, Acoustic microscopy by atomic force microscopy. Appl. Phys. Lett. 64, 1493–1495 (1994).

138. L. Cazals, A. Desolneux, S. Huotari, L. Dalecky, C. Sahle, A. Mirone, S. X. Cohen, L. Bertrand, Digital twin enables radiosensitive organic speciation in 3D. Sci. Adv. 11, eadw5444 (2025).

139. K. R. Hardy, D. Atlas, K. M. Glover, Multiwavelength backscatter from the clear atmosphere. J. Geophys. Res. 71, 1537–1552 (1966).

140. H. Ottersten, Atmospheric structure and radar backscattering in clear air. Radio Sci. 4, 1179–1193 (1969).

141. I. M. Vellekoop, A. P. Mosk, Focusing coherent light through opaque strongly scattering media. Opt. Lett. 32, 2309–2311 (2007).

142. S. Rotter, S. Gigan, Light fields in complex media: mesoscopic scattering meets wave control. Rev. Mod. Phys. 89, 015005 (2017).

143. G. J. Mazzaro, A. F. Martone, K. I. Ranney, R. M. Narayanan, Nonlinear radar for finding RF electronics: system design and recent advancements. IEEE Trans. Microw. Theory Tech. 65, 1716–1726 (2017).

144. K. A. Gallagher, R. M. Narayanan, G. J. Mazzaro, A. F. Martone, K. D. Sherbondy, Static and moving target imaging using harmonic radar. Electronics 6, 30 (2017).

145. A. Mishra, C. Li, A review: recent progress in the design and development of nonlinear radars. Remote Sens. 13, 4982 (2021).

146. J. Hunt, T. Driscoll, A. Mrozack, G. Lipworth, M. Reynolds, D. Brady, D. R. Smith, Metamaterial apertures for computational imaging. Science 339, 310–313 (2013).

147. M. F. Insana, R. F. Wagner, D. G. Brown, T. J. Hall, Describing small-scale structure in random media using pulse-echo ultrasound. J. Acoust. Soc. Am. 87, 179–192 (1990).

148. M. L. Oelze, J. Mamou, Review of quantitative ultrasound: envelope statistics and backscatter coefficient imaging and contributions to diagnostic ultrasound. IEEE Trans. Ultrason. Ferroelectr. Freq. Control 63, 336–351 (2016).

149. B.-K. Koo, A. Erglis, J.-H. Doh, D. V. Daniels, S. Jegere, H.-S. Kim, A. Dunning, T. DeFrance, A. Lansky, J. Leipsic, J. K. Min, Diagnosis of ischemia-causing coronary stenoses by noninvasive fractional flow reserve computed from coronary computed tomographic angiograms: Results from the prospective multicenter DISCOVER-FLOW study. J. Am. Coll. Cardiol. 58, 1989–1997 (2011).

150. R. J. Ober, S. Ram, E. S. Ward, Localization accuracy in single-molecule microscopy. Biophys. J. 86, 1185–1200 (2004).

151. L. Sandrin, M. Tanter, S. Catheline, M. Fink, Shear modulus imaging with 2-D transient elastography. IEEE Trans. Ultrason. Ferroelectr. Freq. Control 49, 426–435 (2002).

152. J. Bercoff, M. Tanter, M. Fink, Supersonic shear imaging: A new technique for soft tissue elasticity mapping. IEEE Trans. Ultrason. Ferroelectr. Freq. Control 51, 396–409 (2004).

153. T. Gold, Hearing. II. The physical basis of the action of the cochlea. Proc. R. Soc. Lond. B 135, 492–498 (1948).

154. H. Davis, An active process in cochlear mechanics. Hear. Res. 9, 79–90 (1983).

155. S. T. Neely, D. O. Kim, An active cochlear model showing sharp tuning and high sensitivity. Hear. Res. 9, 123–130 (1983).

156. M. Grossöhmichen, R. Salcher, H.-H. Kreipe, T. Lenarz, H. Maier, The Codacs direct acoustic cochlear implant actuator: Exploring alternative stimulation sites and their stimulation efficiency. PLOS ONE 10, e0119601 (2015).

157. M. Grossöhmichen, R. Salcher, K. Püschel, T. Lenarz, H. Maier, Differential intracochlear sound pressure measurements in human temporal bones with an off-the-shelf sensor. BioMed Res. Int. 2016, 6059479 (2016).

158. A. N. Salt, S. K. Plontke, Pharmacokinetic principles in the inner ear: Influence of drug properties on intratympanic applications. Hear. Res. 368, 28–40 (2018).

159. O. Sartor, J. de Bono, K. N. Chi, K. Fizazi, K. Herrmann, K. Rahbar, S. T. Tagawa, L. T. Nordquist, N. Vaishampayan, G. El-Haddad, C. H. Park, T. M. Beer, A. Armour, W. J. Pérez-Contreras, M. DeSilvio, E. Kpamegan, G. Gericke, R. A. Messmann, M. J. Morris, B. J. Krause, Lutetium-177-PSMA-617 for metastatic castration-resistant prostate cancer. N. Engl. J. Med. 385, 1091–1103 (2021).

160. Z. Hadj-Allal, A. Aarnisalo, A. A. Mäkitie, The Human Hearing Atlas: a canonical map of human hearing. medRxiv 2026.09.14.26363004 [Preprint] (2026); 10.64898/2026.09.14.26363004.

161. D. Zhang, R. Banalagay, J. Wang, Y. Zhao, J. H. Noble, B. M. Dawant, Two-level training of a 3D U-Net for accurate segmentation of the intra-cochlear anatomy in head CTs with limited ground truth training data. Proc. SPIE 10949, 6 (2019).

162. Y. Fan, D. Zhang, R. Banalagay, J. Wang, J. H. Noble, B. M. Dawant, Hybrid active shape and deep learning method for the accurate and robust segmentation of the intracochlear anatomy in clinical head CT and CBCT images. J. Med. Imaging 8, 064002 (2021).

163. Y. Zhao, R. F. Labadie, B. M. Dawant, J. H. Noble, Validation of automatic cochlear implant electrode localization techniques using μCTs. J. Med. Imaging 5, 035001 (2018).

164. A. Micuda, D. Newsted, N. Shakourifar, S. Pandey, A. Alahmadi, K. D. Brown, A. Hagr, J. B. Hunter, J. Müller, K. Rak, H. M. Ladak, S. K. Agrawal, Synchrotron-based deep learning for intracochlear segmentation of clinical scans with international validation. Commun. Med., in press (2026); 10.1038/s43856-026-01873-3.

165. M. Siebrecht, J. J. Briaire, B. M. Verbist, R. K. Kalkman, J. H. M. Frijns, Automated segmentation of clinical CT scans of the cochlea and analysis of the cochlea’s vertical profile. Heliyon 10, e35737 (2024).

166. B. Spahn, J. Voelker, F.-T. Müller-Graff, J. Engert, D. Bauer, A. Kurz, R. Hagen, T. Neun, S. Zabler, K. Rak, Development of an algorithm for correct placement of the basal electrode contact in the context of anatomy-based cochlear implantation: a proof of concept. Audiol. Neurotol. 29, 398–407 (2024).

167. T. Fukazawa, Y. Tanaka, Spontaneous otoacoustic emissions in an active feed-forward model of the cochlea. Hear. Res. 95, 135–143 (1996).

168. A. R. Loiselle, E. de Kleine, P. van Dijk, N. M. Jansonius, Noninvasive intracranial pressure assessment using otoacoustic emissions: an application in glaucoma. PLOS ONE 13, e0204939 (2018).

169. X. Zhou, B. Wang, Y. Wei, S. Hacker, S. Kim, T. Borrillo, A. McCaig, H. Ahmed, Y. Ren, O. Hough, L. Orsini, B. T. Chao, M. McInnis, M. Cypel, M. Liu, J. C. Yeung, L. Del Sorbo, S. Keshavjee, A. T. Sage, Digital twins of ex vivo human lungs enable accurate and personalized evaluation of therapeutic efficacy. Nat. Biotechnol. (2026); 10.1038/s41587-026-03121-4.

170. J. Einhaus, P. Neidlinger, O. Fondeur, M. Sato, S. Anronikov, K. Miyazaki, A. Maechler, J. N. Amar, K. Ando, V. Badea, D. K. Gaudilliere, M. Sabayev, D. Feyaerts, M. Diop, A. S. Tsai, A. Cambriel, E. A. Ganio, R. Lagarde, E. O’Kelly, I. A. Stelzer, J. Hedou, R. J. Wong, Y. J. Blumenfeld, D. J. Lyell, G. M. Shaw, T. T. Oskotsky, M. Sirota, L. C. Giudice, D. K. Stevenson, N. Aghaeepour, B. Gaudilliere, Single-cell-level digital twins for preterm birth prevention strategies. Sci. Adv. 12, eaed2741 (2026).

171. J.-F. Aubry, M. Tanter, M. Pernot, J.-L. Thomas, M. Fink, Experimental demonstration of noninvasive transskull adaptive focusing based on prior computed tomography scans. J. Acoust. Soc. Am. 113, 84–93 (2003).

172. G. T. Clement, K. Hynynen, A non-invasive method for focusing ultrasound through the human skull. Phys. Med. Biol. 47, 1219–1236 (2002).

173. G. von Békésy, Experiments in Hearing (McGraw-Hill, New York, 1960).

174. C. Draeger, M. Fink, One-channel time reversal of elastic waves in a chaotic 2D-silicon cavity. Phys. Rev. Lett. 79, 407–410 (1997).

175. P. Roux, M. Fink, Time reversal in a waveguide: Study of the temporal and spatial focusing. J. Acoust. Soc. Am. 107, 2418–2429 (2000).

176. A. Derode, A. Tourin, M. Fink, Time reversal versus phase conjugation in a multiple scattering environment. Ultrasonics 40, 275–280 (2002).

177. U.S. Food and Drug Administration, 510(k) Premarket Notification K140497: CardioInsight ECVUE Mapping System (FDA, cleared 19 November 2014).

178. U.S. Food and Drug Administration, De Novo Classification Request for FEops HEARTguide, DEN200030: Decision Summary (FDA, granted 8 September 2021).

179. U.S. Food and Drug Administration, 510(k) Premarket Notification K190049: Sim&Size (FDA, cleared 17 September 2019).

180. U.S. Food and Drug Administration, 510(k) Premarket Notification K223809: PrecisionTAVI v1.1 (FDA, cleared 30 May 2023).

181. U.S. Food and Drug Administration, 510(k) Premarket Notification K183195: VIVO (FDA, cleared 14 June 2019).

182. T. Santek, E. Hofmann, C. Milewski, K. Schwager, A. Prescher, Clinical high-resolution imaging of the inner ear by using magnetic resonance imaging (MRI) and cone beam computed tomography (CBCT). J. Pers. Med. 14, 637 (2024).

183. N. T. Jiam, M. Gilbert, D. Cooke, P. Jiradejvong, K. Barrett, M. Caldwell, C. J. Limb, Association between flat-panel computed tomographic imaging-guided place-pitch mapping and speech and pitch perception in cochlear implant users. JAMA Otolaryngol. Head Neck Surg. 145, 109 (2019).

184. A. Kurz, D. Herrmann, R. Hagen, K. Rak, Using anatomy-based fitting to reduce frequency-to-place mismatch in experienced bilateral cochlear implant users: a promising concept. J. Pers. Med. 13, 1109 (2023).

185. M. Pietsch, D. Schurzig, R. Salcher, A. Warnecke, P. Erfurt, T. Lenarz, A. Kral, Variations in microanatomy of the human modiolus require individualized cochlear implantation. Sci. Rep. 12, 5047 (2022).

186. B. Büki, A. Chomicki, M. Dordain, J.-J. Lemaire, H. P. Wit, J. Chazal, P. Avan, Middle-ear influence on otoacoustic emissions. II: contributions of posture and intracranial pressure. Hear. Res. 140, 202–211 (2000).

187. G. R. Long, C. L. Talmadge, Spontaneous otoacoustic emission frequency is modulated by heartbeat. J. Acoust. Soc. Am. 102, 2831–2848 (1997).

188. N. P. Cooper, J. J. Guinan, Separate mechanical processes underlie fast and slow effects of medial olivocochlear efferent activity. J. Physiol. 548, 307–312 (2003).

189. B. C. Backus, J. J. Guinan, Time-course of the human medial olivocochlear reflex. J. Acoust. Soc. Am. 119, 2889–2904 (2006).

190. M. Kössl, G. P. Richardson, I. J. Russell, Stereocilia bundle stiffness: effects of neomycin sulphate, A23187 and concanavalin A. Hear. Res. 44, 217–229 (1990).

191. A. Osses Vecchi, L. Varnet, L. H. Carney, T. Dau, I. C. Bruce, S. Verhulst, P. Majdak, A comparative study of eight human auditory models of monaural processing. Acta Acust. 6, 17 (2022).

192. N. Stasche, H.-J. Foth, K. Hörmann, A. Baker, C. Huthoff, Middle ear transmission disorders: tympanic membrane vibration analysis by laser-Doppler-vibrometry. Acta Otolaryngol. 114, 59–63 (1994).

193. H. H. Nakajima, D. V. Pisano, C. Roosli, M. A. Hamade, G. R. Merchant, L. Mahfoud, C. F. Halpin, J. J. Rosowski, S. N. Merchant, Comparison of ear-canal reflectance and umbo velocity in patients with conductive hearing loss: a preliminary study. Ear Hear. 33, 35–43 (2012).

194. C. Dai, M. W. Wood, R. Z. Gan, Tympanometry and laser Doppler interferometry measurements on otitis media with effusion model in human temporal bones. Otol. Neurotol. 28, 551–558 (2007).

195. G. A. Maugin, M. Rousseau, Wave Momentum and Quasi-Particles in Physical Acoustics (World Scientific, Singapore, 2015), pp. 79–95, 107.

196. M. F. Brown, U. Chawla, S. M. D. C. Perera, in The Biophysics of Cell Membranes, R. M. Epand, J.-M. Ruysschaert, Eds. (Springer, Singapore, 2017), pp. 61-84.

197. A. Kargol, Introduction to Cellular Biophysics, Volume 2: From Membrane Transport to Neural Signalling (Morgan & Claypool, 2019), pp. 2–16, 4-11.

198. H. Jung, K. K. Shung, H. G. Lim, Ultrasonic high-resolution imaging and acoustic tweezers using ultrahigh frequency transducer: integrative single-cell analysis. Sensors 23, 1916 (2023).

199. C. A. Shera, A. Tubis, C. L. Talmadge, Coherent reflection in a two-dimensional cochlea: Short-wave versus long-wave scattering in the generation of reflection-source otoacoustic emissions. J. Acoust. Soc. Am. 118, 287–313 (2005).

200. Z.-C. Lin, H. Lee, G. Wade, Scanning tomographic acoustic microscope: a review. IEEE Trans. Sonics Ultrason. 32, 168–180 (1985).

201. E. M. Burns, Long-term stability of spontaneous otoacoustic emissions. J. Acoust. Soc. Am. 125, 3166–3176 (2009).

202. H. Rask- Andersen, H. Li, H. Löwenheim, M. Müller, K. Pfaller, A. Schrott-Fischer, R. Glueckert, Supernumerary human hair cells: Signs of regeneration or impaired development? A field emission scanning electron microscopy study. Ups. J. Med. Sci. 122, 11–19 (2017).

203. F. Pérez-Cota, R. J. Smith, E. Moradi, L. Marques, K. F. Webb, M. Clark, High resolution 3D imaging of living cells with sub-optical wavelength phonons. Sci. Rep. 6, 39326 (2016).

204. J. A. Tuszynski, Molecular and Cellular Biophysics (Chapman & Hall/CRC, 2008), pp. 166, 201, 269, 428.

205. E. G. Nelson, R. Hinojosa, Presbycusis: A human temporal bone study of individuals with downward sloping audiometric patterns of hearing loss and review of the literature. Laryngoscope 116, 1–12 (2006).

206. P. Z. Wu, L. D. Liberman, K. Bennett, V. de Gruttola, J. T. O’Malley, M. C. Liberman, Primary neural degeneration in the human cochlea: Evidence for hidden hearing loss in the aging ear. Neuroscience 407, 8–20 (2019).

207. A. L. Hodgkin, A. F. Huxley, A quantitative description of membrane current and its application to conduction and excitation in nerve. J. Physiol. 117, 500–544 (1952).

208. N. Bavi, Y. A. Nikolaev, O. Bavi, P. Ridone, A. D. Martinac, Y. Nakayama, C. D. Cox, B. Martinac, in The Biophysics of Cell Membranes, R. M. Epand, J.-M. Ruysschaert, Eds. (Springer, Singapore, 2017), pp. 85-119.

209. A. A. Spector, R. P. Jean, Elastic moduli of the piezoelectric cochlear outer hair cell membrane. Exp. Mech. 43, 355–360 (2003).

210. H. P. Wit, A. Bell, Something in our ears is oscillating, but what? A modeller’s view of efforts to model spontaneous emissions. J. Assoc. Res. Otolaryngol. 25, 313–328 (2024).

211. C. A. Shera, J. J. Guinan Jr., in Active Processes and Otoacoustic Emissions in Hearing, G. A. Manley, R. R. Fay, A. N. Popper, Eds. (Springer, New York, 2008), pp. 305–342.

212. C. Demené, J. Robin, A. Dizeux, B. Heiles, M. Pernot, M. Tanter, F. Perren, Transcranial ultrafast ultrasound localization microscopy of brain vasculature in patients. Nat. Biomed. Eng. 5, 219–228 (2021).

213. C. Huang, W. Zhang, P. Gong, U.-W. Lok, S. Tang, T. Yin, X. Zhang, L. Zhu, M. Sang, P. Song, R. Zheng, S. Chen, Super-resolution ultrasound localization microscopy based on a high frame-rate clinical ultrasound scanner: An in-human feasibility study. Phys. Med. Biol. 66, 08NT01 (2021).

214. G. E. Greaves, D. Kiryushko, H. W. Auner, A. E. Porter, C. C. Phillips, Label-free nanoscale mapping of intracellular organelle chemistry. Commun. Biol. 6, 583 (2023).

215. K. H. Ng, J. H. D. Wong, G. D. Clarke, Problems and Solutions in Medical Physics: Diagnostic Imaging Physics (CRC Press, Boca Raton, FL, 2018), p. 121.

216. A. Bedoux, P. Ropero, Y. Bouleau, R. Devillard, L. Gemini, D. Bonnard, O. Kérourédan, Enhancing round window membrane permeability for inner ear drug delivery: a systematic review. Tissue Eng. Part B Rev. (2026); 10.1177/19373368261451024.

217. N. Creber, M. Bance, Surgical approaches to inner ear therapies. Curr. Opin. Otolaryngol. Head Neck Surg. 33, 306–311 (2025).

218. D.-K. Kim, Recent advances in functionalized nanoparticles for targeted and controlled inner ear therapy via localized cochlear delivery. J. Audiol. Otol. 29, 159–165 (2025).

219. Z. Xuan, X. Maimaitikelimu, J. Zhan, M. Li, J. Gan, H. Wang, Engineered inner ear drug delivery systems for hearing loss treatment. Research 9, 1396 (2026).

220. S. S. Liu, R. Yang, Inner ear drug delivery for sensorineural hearing loss: current challenges and opportunities. Front. Neurosci. 16, 867453 (2022).

