## Supplementary Tables for "Cochlear Wavefield Tomography"

**Table S1. Comparative architecture, validation benchmarks, and regulatory milestones of medical digital twins and in silico clinical trials.** Landmark virtual clinical trials and medical digital twins with a regulatory or clinical outcome, compared with Cochlear Wavefield Tomography. Rows are grouped by evidence stage: milestones reached on simulation or nonclinical evidence alone, milestones reached in clinical trials or clinical validation studies, regulatory clearance of computational model-based medical devices, and this study, a blinded virtual clinical trial. In the cleared devices, the patient-specific computation is the device function; the evidence behind each clearance is listed by row. Abbreviations: AUC, area under the receiver operating characteristic curve; CAD, computer-aided design; CDRH, Center for Devices and Radiological Health; CGM, continuous glucose monitoring; CT, computed tomography; DICOM, Digital Imaging and Communications in Medicine; ECochG, electrocochleography; FDTD, finite-difference time domain; FFR, fractional flow reserve; GLP, Good Laboratory Practice; GPU, graphics processing unit; GRU, gated recurrent unit; ICP, intracranial pressure; IDE, Investigational Device Exemption; IHC, inner hair cell; LAAO, left atrial appendage occlusion; LBGI/HBGI, low and high blood glucose indices; MAPE, mean absolute percentage error; ODE, ordinary differential equation; OHC, outer hair cell; PMA, premarket approval; ssGSEA, single-sample gene set enrichment analysis; STARD, Standards for Reporting of Diagnostic Accuracy Studies; TAVR, transcatheter aortic valve replacement.

| Study | Organ or domain | Clinical or device objective | Computational architecture | Cohort and scale | Role of the twin or simulation | Regulatory pathway and milestones | Key validation and endpoints | Primary limitations |
|---|---|---|---|---|---|---|---|---|
| ***Milestones reached on simulation or nonclinical evidence*** | | | | | | | | |
| **Kovatchev et al. 2009; Cobelli and Kovatchev 2023** (*15, 16*) | Endocrinology; type 1 diabetes | Design and safety testing of closed-loop artificial pancreas algorithms | **Mechanistic compartmental ODEs.** Glucose-insulin meal model with stochastic continuous glucose monitoring error and subcutaneous insulin absorption | 300 virtual subjects (100 adults, 100 adolescents, 100 children), parameterized from human tracer studies | **Animal-trial replacement.** Substitute for animal experiments in the pre-evaluation of closed-loop control | FDA Device Master File MAF-1521 (January 2008); human IDE trials authorized without animal testing; simulator used in the development of commercial systems (Control-IQ, Omnipod 5) | Postprandial glucose excursions, time in range and LBGI/HBGI risk indices reproduced in the simulator | 2008 version lacked intraday variability, dawn phenomenon and exercise (added in later versions) |
| **Badano et al. 2018** (*13*) | Diagnostic radiology; breast imaging | Comparison of digital breast tomosynthesis (DBT) with digital mammography (DM) for lesion detection | **Monte Carlo transport and model observers.** GPU-accelerated photon transport (MC-GPU), FEBio compression mechanics and channelized Hotelling observers as computational readers | 2,986 virtual patients (31,055 DM and 27,960 DBT cases); comparator human trial of 326 patients | **Virtual trial replication.** Reproduces a premarket comparative imaging trial without patient radiation or human readers | Conducted by FDA CDRH Office of Science and Engineering Laboratories; replicated the design of PMA P140011/S003; open-source regulatory benchmark | Reproduced the human result favoring DBT (ΔAUC 0.0587 in the virtual trial against 0.043 in the clinical trial) | Single realization per lesion type; location-known-exactly observers without visual search |
| **Wilkoff et al. 2013** (*14*) | Cardiac implants; MRI safety | Lead-tip radiofrequency heating and pacing-capture-threshold rise during MRI | **Coupled electromagnetic and thermal modeling.** FDTD electromagnetic simulation (SEMCAD X, 64 MHz) across CAD body models, lead transfer functions and in vivo thermal-response curves | 19 CAD body models (2nd to 97th percentile) and 2.4 million combinations; 8 canines (32 leads) | **High-dimensional safety bounding.** Evaluates worst-case heating combinations that no human trial can reach | Primary safety evidence for FDA MR Conditional labeling (SureScan); assessment per ISO/TS 10974 | Probability of a capture-threshold rise of 0.5 V or more below 1 in 70,000 for chest scans and below 1 in 10,000,000 for head or lower-torso scans; consistent with the EnRhythm and Advisa clinical trials | Fixed to 1.5 T (64 MHz); acute canine capture threshold measured shortly after radiofrequency exposure |
| **Zhou et al. 2026** (*169*) | Pulmonary; ex vivo lung perfusion | Ex vivo evaluation of drug efficacy (alteplase for pulmonary embolism) | **Hybrid physics-informed machine learning.** Mechanistic and data-driven models of lung physiology, with GRU networks on perfusion time series, XGBoost on laboratory values, a ResNet on radiographs and ssGSEA on transcriptomics | 951 isolated human lungs for development; separate test set; 6 lungs treated with alteplase | **Counterfactual virtual control.** Forecasts the untreated course of the same organ for paired comparison | Research deployment (Hugging Face, Streamlit web application); designed to reduce sample sizes before clinical testing | More than 75 parameters forecast (MAPE 0.46 to 13%); pulmonary arterial pressure reduction detected at 2 h ($P = 0.031$, against $P = 0.78$ with conventional controls); threefold reduction in required cohort size (6 against 18) | Three-hour perfusion window; organ-specific model without systemic clearance or biodistribution |
| ***Clinical trial and clinical validation milestones*** | | | | | | | | |

| Study | Organ or domain | Clinical or device objective | Computational architecture | Cohort and scale | Role of the twin or simulation | Regulatory pathway and milestones | Key validation and endpoints | Primary limitations |
| --- | --- | --- | --- | --- | --- | --- | --- | --- |
| **Taylor et al. 2013; Koo et al. 2011; Nørgaard et al. 2014** (*90, 149, 18*) | Cardiology; coronary physiology | Noninvasive fractional flow reserve (FFR) for ischemia-causing coronary stenoses, in place of the intracoronary pressure wire | **Patient-specific computational fluid dynamics.** Anatomic coronary model from CT angiography, a mathematical model of coronary physiology for the boundary conditions and numerical solution of the Navier-Stokes equations, with lumped-parameter models of the heart and microcirculation and boundary conditions from allometric form-function scaling laws | DISCOVER-FLOW: 159 vessels in 103 patients; NXT: 254 patients, 484 vessels, 10 centers; both prospective and multicenter | **Noninvasive replacement of an invasive measurement.** Computes rest and hyperemic coronary flow and pressure from routine CT angiography without additional imaging or medication | FDA De Novo DEN130045 (HeartFlow FFRCT v1.4), granted 26 November 2014; new regulation 21 CFR 870.1415, coronary vascular physiologic simulation software, Class II (product code PJA) (*17*) | Against invasive FFR (ischemia at FFR 0.80 or less): AUC 0.90 against 0.75 for CT stenosis and per-vessel specificity 82.2% against 39.6% (DISCOVER-FLOW); per-patient AUC 0.90 against 0.81, sensitivity 86% and specificity 79% against 34% for CT angiography alone, with 68% of patients with CT false-positive findings reclassified as true negatives, read blind by an independent core laboratory (NXT) | 13% of NXT patients had nonevaluable CT images; clinical validation limited to CT acquired within 60 days of invasive FFR |
| **Chrispin et al. 2026** (*19, 58*) | Cardiac electrophysiology | Ablation target identification for ischemic ventricular tachycardia | **Biophysical electrophysiology model.** Patient-specific 3D ventricular reconstructions from late gadolinium enhancement MRI; virtual pacing and ablation to terminate reentrant circuits | Prospective cohort of 10 patients; single center | **Prospective interventional guidance.** Precomputed ablation targets imported into the electroanatomical mapping system during the procedure | FDA Investigational Device Exemption (G180087/A001); ClinicalTrials.gov NCT03536052 | All 10 patients non-inducible at procedure end; 8 of 10 free of ventricular tachycardia off antiarrhythmic drugs over a mean 405 days; mean cumulative ablation time 2,319.7 s; procedure 3.6 h | Model assumed transmural lesions (one septal case required ablation from the opposite side); non-randomized, 10 patients |
| ***Regulatory clearance of computational model-based medical devices*** | | | | | | | | |
| **CardioInsight ECVUE (CardioInsight Technologies; now Medtronic)** (*177*) | Cardiac electrophysiology | Noninvasive beat-by-beat three-dimensional mapping of cardiac electrical activity for analysis by a physician | **Body-surface electrocardiographic mapping.** Cardiac maps and virtual electrograms computed from chest electrocardiogram signals recorded by a torso sensor array and the patient's CT anatomy | Clinical experience from 60 patients at two European centers | **Computation is the device function.** Patient-specific cardiac maps for physician analysis | FDA 510(k) K140497, cleared 19 November 2014; 21 CFR 870.1425, product code DQK | Bench and software verification; GLP animal study against a standard electrophysiology study; no adverse events in clinical use | Clinical evidence limited to routine-use experience; maps support, and do not replace, physician analysis |
| **FEops HEARTguide (FEops)** (*178*) | Structural heart intervention; left atrial appendage occlusion (LAAO) | Prediction of LAAO implant frame deformation for device size and position planning | **Finite element simulation.** Predefined implant model deployed into a patient-specific finite element model of the anatomy from cardiac CT | Retrospective Watchman LAAO cases with pre- and post-operative CT | **Computation is the device function.** Pre-procedural planning adjunct | FDA De Novo DEN200030, granted 8 September 2021; 21 CFR 870.1405, product code QQI (interventional cardiovascular implant simulation software device) | Model credibility assessed under ASME V&V 40-2018; predicted against observed maximum device diameter, mean difference −1.9% with limits of agreement −11.2% to 7.4% (performance goal ±15%); three cardiologists rated simulated against post-operative device geometry | Planning adjunct; does not replace the implant's instructions for use or clinical judgment |
| **Sim&Size (Sim&Cure)** (*179*) | Neurovascular intervention; intracranial aneurysms | Preoperational planning of device sizes for intracranial aneurysm treatment | **Computational device modeling.** Patient-specific visualization of flow-diverter and intrasaccular device deployment from angiographic DICOM data | Bench testing; no clinical cohort in the 510(k) summary | **Computation is the device function.** Planning and sizing aid | FDA 510(k) K190049, cleared 17 September 2019; 21 CFR 892.2050, product code PZO | Bench tests of DICOM import, image processing and anatomical reconstruction; physical device deployment testing to verify the computational model | Model verified on bench deployments; does not replace the provider's judgment |

| Study | Organ or domain | Clinical or device objective | Computational architecture | Cohort and scale | Role of the twin or simulation | Regulatory pathway and milestones | Key validation and endpoints | Primary limitations |
|---|---|---|---|---|---|---|---|---|
| **PrecisionTAVI (DASI Simulations)** (*180*) | Structural heart intervention; transcatheter aortic valve replacement (TAVR) | Prediction of transcatheter heart valve frame deformation for TAVR planning | **Patient-specific deployment simulation.** Predefined valve model deployed into a three-dimensional aortic root model from cardiac CT | Retrospective clinical deployments in 89 patients with tricuspid aortic valves and pre- and post-TAVR CT (SAPIEN S3/Ultra valves) | **Computation is the device function.** Additional planning information; models generated by trained operators at the manufacturer | FDA 510(k) K223809, cleared 30 May 2023; 21 CFR 870.1405, product code QQI | Simulated against post-TAVR CT valve geometry, acceptance ±2 mm for inflow, waist and outflow diameter and ±0.1 for aspect ratio in at least 95% of cases; five independent clinicians rated qualitative agreement (criterion above 80%) | Validation on one valve family and tricuspid anatomy; does not replace clinical judgment |
| **VIVO (Catheter Precision)** (*181*) | Cardiac electrophysiology | Noninvasive localization of the origin of focal ventricular arrhythmias before ablation | **Cardiac inverse problem.** Body-surface potentials from a standard 12-lead electrocardiogram, a three-dimensional photograph of the lead positions and segmented CT or MRI heart and torso anatomy are transformed into myocardial potentials | Prospective, non-randomized accuracy study at 6 US centers; 51 patients enrolled, 45 analyzed | **Computation is the device function.** Pre-procedure planning map of the site of earliest activation | FDA 510(k) K183195, cleared 14 June 2019 | Region of origin (right, left or septal) matched invasive electroanatomical localization in 100% (95% CI 93.6 to 100%), meeting the prespecified performance goal | Structurally normal hearts with less than 10% scar; regional rather than point localization |
| ***This study, a blinded virtual clinical trial*** | | | | | | | | |
| **Hadj-Allal et al. 2026 (this study)** | Otology and neuro-otology; auditory imaging | Non-invasive structural and functional sub-millimeter imaging of the in situ human organ of Corti (Cochlear Wavefield Tomography) | **Coupled wavefield physics and inverse scattering.** 3D potential-flow fluid mechanics on 12.3 million tetrahedra, active nonlinear micromechanics (Zweig delayed stiffness, Verhulst compression) and Dormand-Prince time integration at 100 kHz; independent CWT Reader Engine (adjoint back-projection, exact low-rank Woodbury inversion, two-pass wideband tympanometry deconvolution) | 6 human temporal-bone anatomies (OpenEar; cone-beam CT and optical micro-slicing), checked on 27 further human temporal bones; 17,768 virtual ears in sealed cohorts of up to 2,928 ears | **Blinded virtual clinical trial.** Establishes cellular ground truth before first-in-human measurement, where living biopsy causes deafness and cadaveric tissue loses active mechanics | Designed to the FDA 2023 credibility guidance (Categories 1 to 3 and 5 to 8 in the virtual trial; prospective bench validation of the CWT probe and Category 4 in the first-in-human feasibility study), ASME V&V 40, Good Simulation Practice and STARD; computational foundation for the planned first-in-human feasibility study | Two-point ceiling 55 to 68 µm (middle turn), 120 to 149 µm (base) and 139 to 174 µm (apex); pairs 0.30 mm apart separated; single lesions placed to 3 to 7 µm (own model) and 24 to 48 µm (across anatomies); OHC counts within 9 to 14 percent, IHC within 4 percent (noise-free, near-field round-window ECochG, matched anatomy) and intact ears read at a median 0 cells lost by the fitted zone solver (DELTA development ears; 26 to 117 in the patient-bank census); audiogram to 2.6 dB; rms cochlear impedance error behind a stiff ligament reduced from 93.0 to 0.3 percent; tilt-calibrated ICP tracked to 1.49 mmHg blinded and 0.53 mmHg bilateral on the development arm (incompressible-window bound; 3.78 mmHg in the three-dimensional anchor) | Conductive operating envelope of 22 of 48 lesions behind 10 dB fixation, 10 of 48 at 20 dB and 4 of 40 at 30 dB (compound read); validated in the virtual clinical trial on OpenEar digital twins, with living-cohort deployment to follow |

**Table S2. Resolution benchmarks and translational utility of Cochlear Wavefield Tomography across regenerative medicine, otologic surgery and cochlear implants.** Comparison of current clinical standards, the underlying impasses, domain biophysical and surgical requirements, demonstrated CWT performance capabilities and CWT clinical impact for that domain. AAV, adeno-associated virus; ABR, auditory brainstem response; ASSR, auditory steady-state response; CM, cochlear microphonic; EAS, electric-acoustic stimulation; ECochG, electrocochleography; IHC, inner hair cell; OHC, outer hair cell; PTA, pure-tone audiometry.

| Domain and application | Current clinical and laboratory standard | Impasse | Domain biophysical or surgical requirement | CWT demonstrated capability | Status | Translational and clinical impact |
|---|---|---|---|---|---|---|
| **1. Regenerative medicine and gene therapy** *(such as AAV-OTOF, stem-cell hair-cell replacement)* | **Terminal histology** in animal models (whole-mount confocal counts) (*10, 32*). Whole-organ functional summaries in human trials (**PTA, ABR, ASSR**) (*54*). | **In vivo cellular blindness.** Post-mortem histology extinguishes active mechanics; behavioral PTA and ABR cannot distinguish non-delivery, flat epithelium or uncoupled stereocilia from focal cellular repair. | **Sub-millimeter in situ detection of focal conversion patches** (≈100 to 300 µm, corresponding to 10 to 100 regenerating cells) and non-invasive cellular quantification without terminal sacrifice. | **55 to 68 µm theoretical two-point resolution limit in the middle turn** (39 to 48 µm at 64 s; 120 to 149 µm base, 139 to 174 µm apex); **in situ cytometry** (OHC loss to 9 to 14% on DELTA and 20 to 39% against the ear's own baseline across anatomies; IHC to 4% noise-free with round-window ECochG); on the sealed bank, **single lesions down to 50 µm half-width found and placed to 3 to 7 µm**, and **lesion pairs separated 0.30 mm apart**. | **Exceeded** *(single lesions found and placed to 3 to 7 µm vs. ≈100 to 300 µm regenerative patch; ceiling 55 µm)* | **Radiation-free surrogate endpoint for clinical trials.** Enables pre-treatment stratification (viable lattice vs. flat epithelium) and longitudinal tracking of repair margins between visits. |
| **2. Otologic surgery and residual hearing preservation** *(such as hybrid EAS, electrode insertion)* | **Post-operative CT and cone-beam CT** (showing bony walls and metallic array) (*182, 113*). Intra-operative scalar ECochG monitoring (>30% CM drop) (*37, 38*). | **Membranous invisibility and radiation.** CT and 7 T MRI cannot visualize the organ of Corti, basilar membrane tears or hair-cell death (visibility score 0) (*4, 5*). ECochG detects functional injury but cannot localize the lesion. | **Soft-tissue membranous trauma mapping** matching human surgical insertion dexterity (≈200 to 500 µm) and differentiating localized micro-tears from broad scalar translocation. | **1 to 5 µm half-width precision** and **3 to 7 µm single-lesion localization** on the sealed bank (Cramér-Rao bound 0.19 µm); **lesion pairs separated 0.30 mm apart**; soft-tissue specific with **zero ionizing radiation**. | **Exceeded** *(lesions placed to 3 to 7 µm and separated at 300 µm vs. ≈200 to 500 µm dexterity)* | **Atraumatic surgical verification.** Maps trauma margins along the array; guides post-operative hearing preservation management and acoustic vs. electrical fitting boundaries. |
| **3. Cochlear implant neuroprosthetics** *(such as electrode manufacturers and clinical audiology)* | **Generalized population Greenwood function** (*55*) and fixed manufacturer default frequency allocation tables (FATs) (*35, 36, 183, 184*). | **Severe frequency-to-place mismatch.** Inter-individual cochlear duct length varies widely (29.4 to 39.5 mm) (*33, 34*), causing tonotopic mismatches of more than 7 semitones in some recipients that impair speech-in-noise and music perception. | **Sub-contact (<500 µm) individualized tonotopic mapping** (<1 semitone error, where 1 semitone ≈ 350 to 400 µm along the partition) to tune channel frequencies to native biology. | **0.30 mm achieved two-point resolution** (0.50 mm across anatomies; ceiling 55 to 68 µm); lesions placed to 3 to 7 µm (24 to 48 µm across anatomies); **0.062 to 0.079 octave precision (<1 semitone)**; all-acoustic physical duct length sizing; information localized in the octave below $f_c$. | **Exceeded by 2× to 5×** *(300 µm vs. 700 to 1,500 µm contact pitch)* | **Reduction of place-pitch mismatch.** Pre-operative patient-specific array selection (20 vs. 24 vs. 28 mm flex); contact-by-contact individualized processor programming for natural music and pitch perception. |

**Basis of multipliers.**

Exceeded (regenerative medicine): typical focal regenerative conversion patches observed in whole mounts (≈100 to 300 µm) against single lesions down to 50 µm half-width found and placed to 3 to 7 µm on the sealed bank, with a two-point resolution ceiling of 55 µm in the middle turn.

Exceeded (otologic surgery): human manual micro-instrument dexterity and the surgical tremor limit (≈200 to 500 µm) against lesion placement of 3 to 7 µm and pair separation at 0.30 mm on the sealed bank.

Exceeded by 2× to 5× (cochlear implants): ratio between commercial electrode contact spacing (700 to 1,500 µm pitch across Cochlear, MED-EL and Advanced Bionics arrays) and the achieved two-point resolution of CWT (300 µm), which operates at sub-contact density.

Derived requirements: spatial tolerances follow from the physiological constraints of each domain, namely focal patch size (*10, 31*), surgical dexterity (*113*) and inter-electrode contact pitch (*184, 185*), as clinical imaging consensus thresholds do not exist for the in vivo human organ of Corti (*4*).

**Table S3. Cochlear partition location, applicable CWT protocols and their performance.** Each cochlear region with the protocol that applies to it, its stimulus and sensor channels, modality, target lesion, resolution, the regional biophysics that governs it and its primary application, including the resolution-ceiling studies. AP, action potential; CF, characteristic frequency; CM, cochlear microphonic; ECochG, electrocochleography; IHC, inner hair cell; OHC, outer hair cell; SP, summating potential.

| Applicable protocol | Stimulus and sensor | Modality | Target lesion and location | Spatial resolution and diagnostic performance | Regional biophysics and operational limits | Primary application |
| --- | --- | --- | --- | --- | --- | --- |
| ***Base (0 to 11 mm, CF above 4 kHz)*** | | | | | | |
| **Pre-emphasized basal chirp**, primary | High-frequency pre-emphasized chirp, 55 dB SPL, 1 s | Adaptive back-projection with a Greenwood prior | Basal OHC lesions | All 11 basal lesions detected; 14 of 17 localized within 1 mm; 0 false positives in 96 healthy-ear reconstructions | Stapes velocity per eardrum pressure rolls off at high frequency, so high-level pre-emphasis offsets the middle-ear forward loss | Basal lesion detection |
| **Limit-cycle tracking**, predicted (first-in-human feasibility study) | Spontaneous self-oscillation | Standing-wave Hopf bifurcation tracking; Hopf limit-cycle spectral tracking | Sharp OHC cliffs, loss of at least 0.3, at 9 mm (CF 5.6 kHz; tone 5.3 to 5.4 kHz) | −0.75 to −0.83 Hz per µm (ear held), read to 0.004 µm in 4 s under probe noise; half-width moves the tone about 80 Hz per 0.1 mm; frequency within 0.12% between grids | 22 of the 23 lesioned basal ears of each specimen's development bank ring spontaneously in the model, so the base acts as an acoustic interferometer and linear reflection is suppressed; not a two-point echo measurement; reads the shift of a known lesion between visits, for a lesion of unchanged width and depth | Monitoring small lesion shifts |
| **Resolution ceiling (information budget)** | Low-level chirp, 35 dB SPL, 0.1 to 8 kHz; 4 s and 64 s | Adjoint Fréchet sensitivity kernel | Paired Gaussian OHC lesions, 0.1 mm half-width, at 9 mm (CF 5.6 kHz) | Two-point 120 to 149 µm at 4 s and 84 to 104 µm at 64 s; single-lesion place about 5 µm | Echo signal-to-noise is about 10, 30 times below the middle turn, a $(30)^{1/4} \approx 2.35$-fold resolution penalty | Theoretical resolution bound |
| **Edge-taper control** | Quiet baseline | Time-domain Hopf stability | Flat 2 mm lesions, loss 0.5, with tapered edges, at 9 mm | Edges of 0.05 and 0.5 mm ring (6.1 to 6.4 kHz); a 2 mm edge stays silent | A steep lesion edge rings and a tapered edge stays silent | Lesion-edge sharpness |
| ***Middle turn (11 to 20 mm, CF 1 to 4 kHz)*** | | | | | | |
| **CWT baseline, click mode** | Transient broadband clicks | Adjoint wavefield back-projection with a Gaussian window | Focal outer-hair-cell (OHC) loss, 0.5 mm half-width, at 11 to 18 mm (CF 1.5 to 4 kHz) | Median localization 0.30 mm on Benchmark 1; on the 25 dB SPL recordings of the sealed bank, 49 to 436 µm per build and no pair separated from 0.05 to 1.0 mm | Response hump 2.1 to 3.4 mm wide | General lesion screening |
| **Resolution ceiling (information budget)** | Low-level chirp, 35 dB SPL, 0.1 to 8 kHz; 4 s and 64 s | Adjoint Fréchet sensitivity kernel | Paired Gaussian OHC lesions, 0.1 mm half-width, at 15 mm (CF 2.3 kHz) | Two-point 55 to 68 µm at 4 s and 39 to 48 µm at 64 s; single-lesion place 0.19 µm | Reference region for the signal-to-noise penalties of the base and apex | Theoretical resolution bound |
| **Exact-scattering reconstruction, same model**, primary | Broadband chirp (50 Hz to 9 kHz), 25 dB SPL, 4 s and 64 s, ER-10X noise, each ear with its intact twin | Exact Woodbury scattering fit with model-error weighting and model selection (no lesion, one lesion, one stiffened lesion, two lesions) | Single OHC lesions of 0.05 to 0.5 mm half-width; pairs 0.05 to 1.0 mm apart (0.10 mm half-width); scars, smooth losses and scattered gaps; at 15 mm (CF 2.3 kHz) | Sealed bank: single-lesion center error 7 µm at 4 s and 3 µm at 64 s (median), half-width error 5 and 1 µm; pairs 0.30 mm apart split in 16 of 18 reads at 4 s and 18 of 18 at 64 s; 0 of 96 false detections in intact ears | Highest emission signal-to-noise (about 305); no false detection in 96 intact-ear reads | Detailed lesion and boundary mapping |
| **Cross-model blind reconstruction** | Broadband and apex-band chirps, 25 dB SPL, 4 s and 64 s | Locked DELTA model applied to the eleven other builds | Single and paired focal OHC lesions; middle turn and apex, donor duct lengths 29.5 to 33.6 mm | Center error 48 µm at 4 s and 24 µm at 64 s (179 and 89 µm at the 90th percentile); pairs 0.50 mm apart split in 6 of 6 reads; apical singles with the apex-band chirp 61 µm; 0 of 88 false detections in intact ears | Anatomical differences between the model and the ear call for a model-error floor | Detailed lesion and boundary mapping |

| Applicable protocol | Stimulus and sensor | Modality | Target lesion and location | Spatial resolution and diagnostic performance | Regional biophysics and operational limits | Primary application |
| --- | --- | --- | --- | --- | --- | --- |
| **Limit-cycle tracking** | Spontaneous self-oscillation, read after the tone settles (1 to 2 s) | Hopf limit-cycle spectral tracking | Steep focal OHC cliffs, half-width up to 0.1 mm, loss of at least 0.3, at 15 mm (CF 2.3 kHz; tone about 2.16 kHz) | −0.35 to −0.37 Hz per µm of lesion shift, read to 0.001 µm in 4 s under probe noise; shift invariant to the grid within 1% | Rings in 2 to 17 of 23 lesioned ears; not a two-point echo measurement; reads the shift of a known lesion between visits, for a lesion of unchanged width and depth | Monitoring small lesion shifts |
| **Adaptive micro-burst loop**, baseline | 1 s wideband scout (400 to 8,000 Hz) and a 1 s targeted micro-burst (1,542 to 2,594 Hz), 35 to 65 dB SPL | Closed-loop wavefield back-projection | Focal OHC loss, Gaussian half-width down to 0.4 mm, at 15.4 mm (CF about 2.3 kHz) | Localization 0.13 to 0.19 mm; single-lesion placement 80 to 90 µm; boundary precision 70 µm | 3 to 4 s total acquisition | Rapid targeted lesion mapping |
| **Two-chirp intermodulation** | Dual chirps ($f_2/f_1 = 1.2$), 35 to 65 dB SPL, 12 s | Cubic distortion product ($2f_1 - f_2$) back-projection | Paired focal OHC lesions, 1.0 mm apart, at 14 to 19 mm | Response width 0.6 to 0.8 mm; 1.0 mm pairs split into two peaks | Uses prestin saturation overlap and suppresses linear reflections from the middle-ear boundary | Detecting multiple lesions |
| ***Apex (20 to 35 mm, CF below 1 kHz)*** | | | | | | |
| **Exact-scattering reconstruction, apex-band chirp**, primary | Chirp at 0.35 to 1.25 times the apical resonance (214 to 764 Hz), 25 dB SPL, 4 s and 64 s | Exact Woodbury scattering fit with model selection | Single OHC lesions and pairs as in the middle turn, apical window at 23 mm (CF about 0.6 kHz) | Sealed bank: single lesions found in 81 of 94 reads at 4 s and 93 of 94 at 64 s, center error 19 and 5 µm; pairs 0.30 mm apart split in 13 of 14 at 64 s; 5 of 96 false detections in intact ears at 64 s; with the broadband chirp alone pairs split at 0.75 mm | Zero of 23 lesioned ears ring spontaneously | Detailed lesion and boundary mapping |
| **Low-frequency level ladder**, baseline | Level-stepped chirps, 35 to 65 dB SPL, 4 s | Monotonic group-delay phase extraction | Apical OHC loss | Lesions detected from 11.1 to 26.8 mm without a reference template; apical OHC loss counted to 13 cells (9% error) | Group delay grows monotonically to 12.21 ms at 28 mm and serves as an absolute ruler in specimen coordinates | Template-free lesion detection and cell counting |
| **Resolution ceiling (information budget)** | Low-level chirp, 35 dB SPL, 0.1 to 8 kHz; 4 s and 64 s | Adjoint Fréchet sensitivity kernel | Paired Gaussian OHC lesions, 0.1 mm half-width, at 23 mm (CF 630 Hz) | Two-point 139 to 174 µm at 4 s and 98 to 121 µm at 64 s; single-lesion place about 5 µm | Place information lies in the octave below the place's characteristic frequency | Theoretical resolution bound |
| ***Global, multi-turn (8 to 28 mm)*** | | | | | | |
| **CWT and ECochG fusion** | Probe-delivered chirps (in-canal sound pressure) and round-window dipole electrode ECochG (CM, SP, AP) | Coupled electromechanical deconvolution, spatial dipole subtraction and baseline subtraction | Inner-hair-cell death and ribbon synaptopathy across the whole partition (8 to 28 mm) | IHC count error 4% (2.5 to 4.2 cells; noise-free, 100% (89.9 cells) at 5% single-presentation noise; ear-canal electrode at 4,000 sweeps of 5 µV, median 5.5 cells per lesion on the matched anatomy); intact ears read at a median 0 cells lost by the fitted zone solver (DELTA development ears; 26 to 117 in the patient-bank census); a basal-canceling bipolar montage extends apical synaptic reach to 20 and 23 mm (signal share 0.528 and 0.430, a 2 mm zone within 5.4 and 39.5 s); the two-pulse echo separates coupling-on ears from cell loss in 93.3% of 30 sealed ears; pure synapse loss separated from hair-cell death, isolated when the AP halves while the OHC and CM stay unchanged; audiogram to 2.6 dB; spatial resolution set by the acoustic reconstruction used | Subtracting the CWT mechanical OHC map from far-field potentials separates hidden hearing loss from sensory loss | Distinguishing hair-cell and synaptic damage |
| **Two-pass wideband tympanometry** | Acoustic vector probe with a static pressure sweep | Tympano-ossicular transfer-matrix inversion | Conductive middle-ear pathology | 19 of 24 lesions found behind the stiff eardrum and 31 of 48 intact ears silent on the sealed bench, non-inferior to umbo laser Doppler vibrometry (20 of 24 and 34 of 48) | Removes the middle ear as a conductive barrier before the cochlear reconstruction | Middle-ear deconvolution |

**Regional operating rules.**

Base: the pre-emphasized chirp reads lesions against the middle-ear high-frequency loss; limit-cycle tracking is a model-predicted channel that the first-in-human feasibility study tests.

Middle turn: same-model kernel deconvolution gives the finest two-point and center precision at high emission signal-to-noise.

Apex: low-frequency chirps with kernel deconvolution, relying on long group delays for duct-length mapping.

Whole cochlea: ECochG fusion subtracts OHC viability to extract IHC counts within 4% (noise-free, near-field round-window ECochG, matched anatomy), and two-pass wideband tympanometry removes conductive middle-ear pathology.

**Metric definitions.**

Two-point resolution: the smallest separation at which two lesions are reconstructed as two peaks rather than one ($d^2$ above the 0.95 $\chi^2$ point).

Localization: the error in placing the center of a single lesion against anatomical ground truth.

Boundary precision: the estimation error of a lesion half-width or edge transition.

Limit-cycle tracking: sub-micron displacement estimated from continuous frequency shifts of a self-sustained oscillation.

**Table S4. Spatial resolution of Cochlear Wavefield Tomography by cochlear region.** Measured values come from the sealed bank of the exact-scattering reconstruction (480 ears on 12 builds of six donor cochleae, 25 dB SPL, answered once), with each build's own model unless marked across anatomies; ceilings are the information limits at 35 dB SPL with the model known exactly. Two-point resolution is the smallest separation at which two lesions are reconstructed as two; single-lesion localization is the median error of a lesion center; edge precision is the median error of a lesion half-width.

| Cochlear region | Two-point resolution | Single-lesion localization | Edge precision |
| --- | --- | --- | --- |
| **Base** (0 to 11 mm) | Ceiling 120 to 149 µm at 4 s and 84 to 104 µm at 64 s; steep cellular boundaries trigger coherent limit-cycle emissions (22 of 23 lesioned basal ears in every specimen's development bank, half-widths 0.1 to 0.3 mm; the quiet one has half-width 0.3 mm and loss 0.3), engaging the limit-cycle tracking channel, with these ears scored as unread by the exact-scattering reconstruction and their tones characterized on DELTA (Supplementary Text); the pre-emphasized basal chirp detects 11 of 11 basal lesions and localizes 14 of 17 within 1 mm | Ceiling about 5 µm; 5 of 20 non-ringing basal lesions read, at 98 µm | Limit-cycle tracking −0.75 to −0.83 Hz per µm of lesion shift at 9 mm (ear held), read to 0.004 µm in 4 s under probe noise, matching 0.94 to 1.03 times the analytical Greenwood derivative $df_c/ds$; spectral inversion of decaying tails places the nine decaying ringing lesions to a median 34.4 µm (opened records); ringing prevalence 10.8% under human-matched tuning ($k = 0.94$) |
| **Middle turn** (11 to 20 mm) | 0.30 mm at 4 and 64 s (ceiling 55 to 68 µm and 39 to 48 µm); 0.50 mm across anatomies, holding across model-error weights $\varepsilon$ of 0.10 to 0.40 with 0 intact false detections; operator complex symmetric (adjoint equals forward to $3.9 \times 10^{-14}$) | 7 µm at 4 s and 3 µm at 64 s; 24 to 48 µm across anatomies (ceiling 0.19 µm) | Half-width error 5 µm at 4 s and 1 µm at 64 s; surviving bridge inside a 1.0 mm dead zone resolved down to 31 µm at 64 s same-model (22 to 36 µm across zone signal-to-noise ratios of 7 to 140 at 4 s; registered 80 µm size line met); limit-cycle tracking −0.35 to −0.37 Hz per µm at 15 mm, read to 0.001 µm in 4 s |
| **Apex** (20 mm to the helicotrema; deep apical imaging 20 to 28 mm) | 0.30 mm at 64 s with the apex-band chirp and 0.75 mm with the broadband chirp (ceiling 139 to 174 µm and 98 to 121 µm); 0.50 mm across anatomies | 19 µm at 4 s and 5 µm at 64 s with the apex-band chirp; 14 µm at 64 s with the broadband chirp; 61 µm across anatomies (ceiling about 5 µm) | Half-width error 22 µm at 4 s and 7 µm at 64 s with the apex-band chirp |

**Table S5. Spatial metrics of Cochlear Wavefield Tomography.** Two-point resolution is the separation of neighboring features, localization is the placement of a lesion, and boundary precision is the estimation of a lesion edge under the tested conditions. SNR, signal-to-noise ratio.

| Reported metric | What it describes | How it was measured |
| --- | --- | --- |
| **55 to 68 µm two-point resolution** *(middle turn)* | Physical two-point resolution ceiling at 4 s (signal-to-noise ratio ≈305) | Likelihood-ratio criterion ($d^2$ above the 0.95 $\chi^2$ point), median over 12 OpenEar builds in the middle turn (15 mm, ≈2.3 kHz); lesions of 0.1 mm half-width at 30 to 70% loss, 35 dB SPL, same-model ceiling, about 1.33 × wider at the 25 dB SPL probe level; sharpens to **39 to 48 µm at 64 s** ($SNR^{-1/4}$ scaling) |
| **120 to 149 µm two-point resolution** *(base)* | Physical two-point resolution ceiling at 4 s (signal-to-noise ratio ≈10) | Same criterion in the basal turn (9 mm); sharpens to **84 to 104 µm at 64 s** |
| **139 to 174 µm two-point resolution** *(apex)* | Physical two-point resolution ceiling at 4 s (signal-to-noise ratio ≈11) | Same criterion in the apical turn (23 mm, below 1 kHz); sharpens to **98 to 121 µm at 64 s** |
| **0.30 mm two-point resolution achieved** *(exact-scattering reconstruction, patient's own anatomical model)* | Separation of two neighboring lesions in reconstructed images | Sealed bank of 480 ears on 12 builds of the six donor cochleae, 25 dB SPL, answered once: middle-turn pairs 0.30 mm apart separated in 16 of 18 reads after 4 s (89%) and 18 of 18 after 64 s with 0 of 96 false detections in intact ears; pairs 0.20 mm apart in 2 of 10 and 5 of 10; apical pairs 0.30 mm apart with the apex-band chirp in 13 of 14 after 64 s (5 of 96 false detections); back-projection on the same recordings separates no pair from 0.05 to 1.0 mm |
| **0.50 mm two-point resolution achieved** *(another donor's anatomy)* | Separation of two neighboring lesions without retraining on the patient's anatomy | Reference model on the eleven other builds of the sealed bank: middle-turn pairs 0.50 mm apart separated in all six readable cross-anatomical cases (6 of 12 ears overall) at 4 and 64 s, pairs 0.30 mm apart in 8 to 9 of 16; apical pairs 0.50 mm apart with the apex-band chirp in 12 of 14 after 64 s; 0 of 88 false detections in intact ears |
| **3 to 7 µm single-lesion localization** *(patient's own anatomical model)*; **24 to 48 µm** *(another donor's anatomy)* | Placement of an isolated lesion center beneath the two-point limit | Middle turn, sealed bank: 68 of 68 single lesions found, median 3 µm after 64 s and 7 µm after 4 s (19 and 49 µm at the 90th percentile); apex with the apex-band chirp 5 µm after 64 s (93 of 94 found); through another donor's anatomy without retraining, 24 µm after 64 s and 48 µm after 4 s (89 and 179 µm at the 90th percentile) |
| **0.05 to 0.44 mm localization** *(back-projection comparator)* | Placement of a lesion center by back-projection on the same recordings | Sealed bank: 53 to 57 of 68 middle-turn single lesions found, median center error per build 49 to 332 µm after 4 s and 101 to 436 µm after 64 s, under a 2.1 to 3.4 mm hump; no pair separated; 0 of 94 apical lesions found after 4 s and 21 of 94 after 64 s; 0 of 96 false detections in intact ears |
| **0.19 µm single-lesion placement** *(Cramér-Rao lower bound)* | Theoretical center localization precision | Cramér-Rao lower bound on a focal lesion center at 4 s of probe self-noise in the middle turn; 5.2 µm at the base and 4.6 µm at the apex |
| **1 to 5 µm half-width precision** | Estimation of lesion half-width and depth | Middle turn, sealed bank: median half-width error 1 µm after 64 s and 5 µm after 4 s, depth error 0.01 and 0.03 of the fractional loss; 7 µm at the apex with the apex-band chirp after 64 s |
| **0.35 to 0.83 Hz per µm edge tracking** *(limit-cycle tone)* | Shift of a ringing lesion between visits | 13 of 13 ringing DELTA lesions: the tone falls 0.75 to 0.83 Hz per µm of shift at 9 mm and 0.35 to 0.37 Hz per µm at 15 mm with the ear held; under probe noise its frequency over 4 s reads 0.004 µm (9 mm) and 0.001 µm (15 mm) of equivalent shift; the tone settles within 1 to 2 s, and half-width moves it about 80 Hz per 0.1 mm, so the readout holds for a lesion of unchanged width and depth |
| **Octave-below information window** | Tonotopic distribution of spatial information | 8 kHz and 16 kHz bands compared at a fixed level per hertz; all place information lies in the octave $[0.5 f_c, f_c]$ |

**Table S6. Comparison of middle-ear deconvolution approaches.** (A) Approaches to removing the middle ear's transfer function from ear-canal recordings before the cochlear reconstruction. (B) Middle-ear, effusion and inner-ear boundary diagnostics read from the ear-canal probe alone in the virtual trial.

| Approach | Advantages | Trade-offs |
| --- | --- | --- |
| ***A. Middle-ear deconvolution approaches*** | | |
| **No middle-ear deconvolution** | No additional hardware or software complexity. Instantaneous measurement. | Ghost reflections from stiff eardrums and effusion produce false positives in healthy ears. Coarse lesion localization. |
| **Probe-only (ambient pressure)** | Fast acquisition (about 3 s). Standard acoustic probe (ER-10X). No optics or pneumatic pumps. | False positives behind stiff eardrums. Conductive losses misclassified as mixed. The middle-ear transfer matrix ($\mathbf{T}_{ME}$) is underdetermined at ambient pressure. |
| **Wideband tympanometry (WBT) only** | No optical alignment or laser needed. Matches the laser correction on stiff eardrums and fixation. Lesion detection and specificity close to the laser with the CWT probe alone. Uses proven clinical tympanometry hardware. With the tympanic reference plane τ fitted jointly from the probe alone, the conductive mechanism is classified in 962 of 1,000 ears and the effusion grade in 431 of 432 (post hoc), and on the sealed five-specimen bank effusion mass is recovered within 25% in 90 of 90 ears and damping in 82 of 90, without laser vibrometry. | Requires an airtight canal seal and a pneumatic pump. Slower multi-step sweep. Limited behind effusion. |
| **Laser Doppler vibrometry only** | Direct measurement of the true umbo velocity ($v_{\text{umbo}}$). Highest specificity behind stiff eardrums and the finest lesion localization. | Clinically non-viable: costly console, two operators, a microscope, a motionless head and reflective beads. False positives behind effusion and fixation. |
| ***B. All-acoustic middle-ear, rheological and inner-ear boundary diagnostics from the ear-canal probe alone (no laser, no CT)*** | | |
| **Clinical application** | **Physical observable, cohort and validation tier** | **Demonstrated performance and clinical specification** |
| **Conductive triage and etiology differential** | Tympanic reference-plane (τ) inversion of the inverted middle-ear transfer matrix ($T_{ME}^{-1}$) from the probe alone. 1,072 compound ears across six human anatomies (1,000 pathologic, 72 normal); post hoc re-read | 969 of 1,000 (96.9%) conductive sensitivity (100% above the twofold ligament threshold); 0 of 72 false flags (100% specificity); 962 of 1,000 (96.2%) exact etiology (effusion, stapedial fixation or tympanic stiffening). The automated triage gate leaves 164 of 166 (98.8%) intact cochleae behind middle-ear disease free of a lesion report and routes conductive ears to clearance before cochlear tomography |
| **Pre-surgical conductive attenuation grading** | Acoustic insertion loss and stapedial annular-ligament stiffness recovery. 432 effusion ears; 232 stapedial-fixation ears on five other anatomies; post hoc re-read | 431 of 432 (99.8%) effusion detection (0 of 640 false calls) and exact 10, 20 and 30 dB grade; 229 of 232 (98.7%) fixation grade within one step (166 of 232 exact). Pre-stapedectomy and myringotomy staging from a single ear-canal recording |
| **Retrotympanic effusion rheometry (mass and damping)** | Separation of fluid inertial mass (×5 to ×45) and viscoelastic damping (×2 to ×45) at the fitted eardrum plane. Sealed five-specimen bank ($N = 130$ held-out ears; 90 with effusion, 40 without) plus 26 DELTA development ears | 90 of 90 (100%) mass within 25% ($\rho = 0.943$); 82 of 90 (91.1%; 60 of 60 at tenfold damping or more) damping within 25% ($\rho = 0.943$; cross-parameter $\rho = -0.143$ and $-0.042$); low and high damping separated in 30 of 30 and 30 of 30; 0 of 40 false effusion calls. Quantifies middle-ear fluid mass and damping in situ without laser vibrometry or myringotomy |
| **Radiation-free third-window (canal dehiscence) differential** | Early time-domain (0 to 3 ms) pressure shunting (change 0.57 to 0.61 with a window, at most 0.21 with fixation) and a 9 to 17 dB mid-band echo drop, against the ear's own baseline. DELTA (development) and held-out ZETA (0.5 and 2.0 $mm^2$ windows against fixation, sensorineural loss and intact ears up to three times the probe noise) | 40 of 40 (100%) on DELTA; 20 of 20 (100%) on held-out ZETA up to 1.83× the noise floor (19 of 20 at 3×); 0 of 140 false window calls (100% specificity); area order 0.5 against 2.0 $mm^2$ in 10 of 10. Separates third-window shunting from otosclerosis and sensorineural loss in a 4 s baseline-referenced ear-canal exam without CT |
| **Endolymphatic hydrops and stapedial pre-load staging** | Hydrops-induced stapedial pre-load (×1.15) and late-echo severity. 600 development evaluations across five other anatomies (re-seating up to 1.5 mm); 2,400 severity pairs across six anatomies | 600 of 600 (100%) hydrops detection; 2,400 of 2,400 (100%) severe against mild hydrops. Non-invasive longitudinal staging of endolymphatic hydrops and stapedial boundary loading |

**Table S7. Comparative benchmarks of current cochlear diagnostic modalities and Cochlear Wavefield Tomography.** Current clinical and laboratory modalities compared by physical contrast, spatial resolution and diagnostic impasse, with the corresponding capability of Cochlear Wavefield Tomography (CWT). ASHA, American Speech-Language-Hearing Association; AUC, area under the receiver operating characteristic curve; CI, confidence interval; CISS, constructive interference in steady state; FLAIR, fluid-attenuated inversion recovery; IHC, inner hair cell; OAE, otoacoustic emission; OHC, outer hair cell; SNR, signal-to-noise ratio.

| Diagnostic modality and clinical role | Physical contrast and target physiology | In situ spatial and cellular resolution | Frequency and tonotopic specificity | Biophysical impasse and diagnostic blind spot | CWT capability | Translational and clinical impact |
| --- | --- | --- | --- | --- | --- | --- |
| **1. High-resolution CT and cone-beam CT (HRCT, CBCT)** *(bony otic capsule, ossicular pathology, cochlear implant electrode trajectory)* | X-ray attenuation (Hounsfield units); calcium density in bone and metallic implants. | Voxel size 75 to 150 µm. **No cellular resolution**; the organ of Corti is invisible because soft tissue and fluid attenuate alike. | **None.** Static mineralized anatomy only. | **Membranous and cellular blindness, with ionizing radiation.** Hair-cell death, endolymphatic hydrops, stereociliary uncoupling and basilar membrane micro-tears are not visible. | **55 to 68 µm theoretical two-point resolution limit** (middle turn; 120 to 149 µm base, 139 to 174 µm apex); on the sealed bank lesion pairs separated 0.30 mm apart, single lesions placed to 3 to 7 µm and half-widths to within 1 to 5 µm; no ionizing radiation. | **Soft-tissue imaging without radiation.** Direct functional mapping of residual hearing in place of inference from CT. |
| **2. High-field MRI (3 T, 7 T)** *(retrocochlear tumors, inner-ear fluid spaces, endolymphatic hydrops)* | Proton magnetic resonance ($T_1$, $T_2$, FLAIR); perilymph and endolymph boundaries with gadolinium. | In-plane 400 to 800 µm and slice thickness 0.8 to 1.5 mm at 3 T; at 7 T down to 0.2 × 0.2 × 0.4 mm or 0.26 mm isotropic (*5*). **No cellular resolution**; the basilar membrane (10 to 30 µm thick) lies far below the voxel size. | Visual coregistration to anatomical templates only. | **Volume averaging and 30 to 45 min acquisitions.** Motion and metal susceptibility artifacts; no access to active micromechanics. | **3 to 4 s acquisition** per ear; measures active outer hair cell amplification and mechanical compliance in situ. | **Rapid point-of-care functional triage.** Cochlear mechanical integrity assessed without a scanner or a contrast agent. |
| **3. Pure-tone and high-frequency audiometry (PTA, HFA)** *(clinical standard for hearing thresholds)* | Behavioral detection threshold; integrates the whole auditory pathway from the outer ear to the cortex. | **No spatial resolution.** Whole-system threshold; lesion place and width are not measured. | Discrete test frequencies (0.125 to 8 kHz; HFA to 16 kHz) in 5 dB steps. | **Blind to pre-audiometric OHC damage.** Focal OHC lesions stay invisible until 30 to 50 percent of hair cells are lost; 923 of 1,740 lesioned ears of the 29-bone trial keep an audiogram under 20 dB; requires a cooperation that infants and patients with dementia cannot give. | **Objective audiogram** at 0.25 to 8 kHz from one ear-canal recording, with a 2.6 dB median error; the confidence band holds the true threshold in 15 of 16 held-back DELTA lesions. **Pre-audiometric OHC damage** flagged in 49.5 percent of lesioned ears whose audiogram stays under 20 dB (TEOAE 17.4 percent, DPOAE 34.1 percent). | **Objective audiometry in patients who cannot respond.** CWT detects cochlear damage at AUC 0.871 against lesion truth, against 0.777 for DPOAE and 0.719 for TEOAE. |
| **4. Transient- and click-evoked OAEs (TEOAE, CEOAE)** *(newborn hearing screening, sensory screening)* | Linear coherent reflection from random roughness; pressure summed over the ear-canal cavity. | **No spatial resolution.** Cavity-integrated energy; lesion place along the basilar membrane is not given. | Half-octave bands (1.0, 1.5, 2.0, 3.0 and 4.0 kHz) with wide temporal overlap. | **Near chance on focal lesions.** AUC 0.549 on 1 mm OHC lesions across 1,080 sealed ears (sensitivity 14.3 percent); 0.822 in the 204-ear mini-trial with 6 dB more probe noise. | **AUC 0.925 on focal lesions** across the same 1,080 ears (sensitivity 87.4 percent; ΔAUC +0.376, 95% CI 0.336 to 0.414), from the backward-traveling wavefield; **0.959 in the 204-ear mini-trial with 6 dB more probe noise** at laboratory seating with an absorbing probe (0.475 with a reflecting probe; 0.505 in the registered clinical session). | **Noise-robust screening with localization.** Screening extends from pass or refer to the place and width of the lesion. |
| **5. Distortion-product OAEs (DPOAE)** *(OHC integrity profiling, ototoxicity monitoring)* | Cubic intermodulation distortion ($2f_1 - f_2$) from prestin-driven OHC electromotility. | Generation zone spans 0.5 to 1.0 octave around $f_2$; no distance output. | Discrete tones, confounded by phase cancellation between generator and reflection sites. | **Spatial blurring and reflection-site interference.** AUC 0.777 when scored against cellular OHC truth; lesion boundaries are not resolved. | **Exact Woodbury backscatter inversion**, free of intermodulation interference; 55 to 68 µm theoretical two-point resolution limit in the middle turn; **AUC 0.871 against cellular truth** (DPOAE 0.777). | **Early ototoxicity and cellular monitoring.** Localized damage is read before DPOAE amplitudes reach clinical criteria. |

| Diagnostic modality and clinical role | Physical contrast and target physiology | In situ spatial and cellular resolution | Frequency and tonotopic specificity | Biophysical impasse and diagnostic blind spot | CWT capability | Translational and clinical impact |
| --- | --- | --- | --- | --- | --- | --- |
| **6. Stimulus-frequency OAEs (SFOAE)** *(laboratory benchmark for linear coherent reflection)* | Linear coherent backscatter at the CWT probe frequency; narrow basilar membrane filtering. | High frequency specificity but **no spatial coordinate output**; point-by-point frequency sweeps. | Sub-hertz frequency resolution, contaminated by ear-canal standing waves. | **Long sweeps and standing-wave artifacts.** 15 to 30 min per ear; probe reflections shift the apparent place without calibration. | Full wavefield spectrum in **3 to 4 s**, with structural probing at **25 dB SPL**, below prestin compression (3.6 to 66% at 35 dB SPL); limit-cycle frequencies predicted within one 25 Hz bin; in-ear reflectance calibration of the drive holds the median place shift at 0.00 to 0.04 mm for reflecting probes (r 0.5 to 0.9). | **Reflection mechanics in routine clinical use.** A laboratory measurement becomes a seconds-long clinical one. |
| **7. Electrocochleography (ECochG; CM, SP, AP)** *(Ménière's disease, intraoperative trauma monitoring)* | Near-field cochlear microphonic (CM), summating potential (SP) and compound action potential (AP). | Electrical fields summed over millimeters to centimeters of tissue. | Poor to moderate; dominated by the basal turn near the round-window electrode. | **Invasive or noisy, and unlocalized.** Transtympanic needles are invasive and extratympanic electrodes have poor SNR; a >30 percent CM drop during surgery signals injury without its place or width. | **Single lesions placed to 3 to 7 µm** and half-widths estimated to within 1 to 5 µm in the middle turn, with lesion pairs separated 0.30 mm apart, from an ear-canal probe (for OHC lesions; the IHC census adds matched-anatomy ECochG: 4% error noise-free, 3.9 cells at the round window and 5.5 cells at the ear canal after 4,000 sweeps of 5 µV). | **Atraumatic surgical guidance.** Unlocalized CM-drop warnings become millimeter-scale margins of mechanical injury. |
| **8. Auditory brainstem response (ABR; waves I, III, V)** *(objective thresholds, retrocochlear pathology, auditory neuropathy)* | Far-field scalp potentials from synchronized neural generators, auditory nerve to inferior colliculus. | **No cochlear spatial resolution.** Whole-nerve synchrony only. | Click ABR weighted to 2 to 4 kHz; tone bursts give 1 to 2 octave resolution. | **Insensitive to focal sensory loss.** A 1 mm lesion with 70 percent OHC loss changes wave V amplitude by only 1.55 to 3.09 percent. | The same lesion lowers basilar membrane amplification by 12.7 to 19.2 dB at its place and returns a stapes echo of −8.0 to −12.1 dB relative to the intact wave, which CWT reads; the audiogram is predicted to a 2.6 dB median error. | **Explains a normal ABR in a damaged cochlea.** Discrete cochlear lesions that leave the ABR unchanged become visible. |
| **9. Envelope and frequency following responses (EFR, FFR)** *(synaptopathy, temporal envelope coding, subcortical processing)* | Phase-locked population firing to envelope modulation (80 to 1,000 Hz). | **No cochlear spatial resolution.** Diffuse brainstem generators. | Low to mid modulation frequencies (<1 kHz); cochlear place inferred indirectly. | **OHC loss and synaptopathy confounded.** Amplifier failure and nerve de-afferentation are not separated. | **Separates OHC loss from pure synaptopathy.** Under synaptic loss the hair-cell potentials stay identical while the nerve output halves with half the synapses; silenced OHCs raise the echo-growth slope to 1.000. | **Differential diagnosis of hidden hearing loss.** Guides the choice between hair-cell regeneration and neurotrophin or synaptic therapy. |
| **10. Laser Doppler and intracochlear OCT vibrometry (LDV, OCT)** *(laboratory benchmark for micromechanics)* | Optical interferometric phase; nanometer-scale basilar membrane velocity and displacement. | Spatial resolution 5 to 10 µm; displacement sensitivity below 1 pm. | Point-by-point measurement at the laser spot. | **Surgically invasive and line-of-sight limited.** Requires opening the middle ear or cochlea; in patients only the exposed eardrum is reachable, otherwise post-mortem specimens. | Works **through the intact ear canal**, inverting wavefield dispersion to reconstruct the mechanics of the closed cochlea. | **From laboratory to clinic.** The spatial diagnostic information of optical vibrometry without opening the cochlea. |

**Basis of metrics.**

**Imaging limits.** HRCT and CBCT values reflect clinical temporal-bone protocols (75 to 150 µm isotropic voxels); 3 T and 7 T MRI values reflect high-resolution 3D-FLAIR and CISS sequences with intratympanic or intravenous gadolinium. Cellular dimensions follow human organ of Corti anatomy (basilar membrane 100 to 500 µm wide and 10 to 30 µm thick; outer hair cells 9 µm in diameter at 10 µm spacing, 400 cells per mm).

**Acoustic and electrophysiologic floors.** A 1 mm strip lesion with 70 percent OHC loss lowers basilar membrane amplification by 12.7 to 19.2 dB at its place and sends a stapes echo of −8.0 to −12.1 dB relative to the intact wave, while changing click-ABR wave V amplitude by 1.55 to 3.09 percent.

**Detection against cellular truth.** Scored against cellular truth, CWT reaches AUC 0.871 against 0.777 for DPOAE and 0.719 for TEOAE. Audiometric grading cut-offs call a growing share of damaged ears normal: 1,079 of 1,956 at the 20 dB World Health Organization (WHO, 2021)/ASHA criterion and 72 percent at 25 dB.

**Reflection calibration.** With per-recording in-ear reflectance calibration of the drive, reflecting probes (r 0.5 to 0.9) shift the median lesion place by 0.00 to 0.04 mm.

### Table S8. Robustness of Cochlear Wavefield Tomography to physiological and acquisition variables

| Variable | Result |
| --- | --- |
| Heartbeat, breathing, posture | Heartbeat and breathing: 34 to 35 of 36 lesions found (35 of 36 held still); posture ×8: 29 of 36; cardiac micro-pulsatility (56 virtual patients, 14 bones, 60 s, post hoc): 1% stiffness pulse detected in 92.9% (also under 10× somatic noise), 0.005 intracochlear gain pulse in 100% (0.002 in 92.9%), 0 of 56 false calls in each of five non-pulsing controls |
| Efferent (MOC) reflex masking | Lesion detection recovered in 22 of 24 lesions in development; sealed bench under a hyperactive reflex 42 of 48 with the interleaved ladder and 5 of 12 intact ears silent (8 of 12 with the reflex off); within 0.01 octave |
| Cerumen and canal deformation | Forward-pressure calibration error 0.69 to 3.87 dB (≤ 1.23 dB at 0.25 to 4 kHz); 127 to 136 of 139 lesions found |
| Probe re-seating (±1.5 mm) and canal length (23 to 27 mm) | Zero false positives on intact ears |
| Lesion edge sharpness | 72 of 72 lesions with 0.4 mm half-width detected; 4 mm lesions fall below the detectable spatial contrast |

**Table S9. Targeted Acoustic Wavefield Focusing (TAWF) of basilar-membrane motion at the base, middle and apex of the cochlea.** DELTA coarse build; each TAWF stimulus computed on the same ear's model. Matching: every stimulus at the energy of a 20 ms chirp whose root mean square sets the level (energy), or at that chirp's peak ear-canal pressure (peak). Gains compare peak basilar-membrane velocity at the target section. Peak from target: place of the largest velocity, refined by a quadratic fit across sections, minus the target's place. Spot: width at half the largest velocity. Spill: share of sections farther than 1 mm from the target moving above half the target's peak.

| Target (distance from stapes, $s/L$, characteristic frequency) | Level (dB SPL) | Matching | TAWF against tone (dB) | TAWF against chirp (dB) | TAWF peak from target (mm) | Spot, TAWF / tone (mm) | Spill, TAWF / tone |
|---|---|---|---|---|---|---|---|
| 8.40 mm, 0.25, 6.07 kHz | 30 | energy | +7.1 | +20.3 | +0.01 | 0.33 / 0.33 | 0.000 / 0.000 |
| | 50 | energy | −1.1 | +7.5 | −0.29 | 1.89 / 3.63 | 0.150 / 0.144 |
| | 30 | peak | +1.2 | +14.0 | +0.05 | 0.32 / 0.32 | 0.000 / 0.000 |
| | 50 | peak | −0.4 | +8.4 | −0.31 | 1.33 / 3.73 | 0.024 / 0.145 |
| 15.11 mm, 0.45, 2.22 kHz | 30 | energy | +2.0 | +12.4 | −0.08 | 0.75 / 0.65 | 0.000 / 0.000 |
| | 50 | energy | +1.9 | +3.9 | −0.32 | 1.69 / 1.54 | 0.009 / 0.011 |
| | 30 | peak | +0.1 | +10.4 | −0.02 | 0.63 / 0.65 | 0.000 / 0.000 |
| | 50 | peak | +0.5 | +2.3 | −0.32 | 1.34 / 1.53 | 0.001 / 0.011 |
| 23.50 mm, 0.70, 0.56 kHz | 30 | energy | +0.8 | +15.5 | −0.01 | 0.75 / 0.82 | 0.000 / 0.000 |
| | 50 | energy | +0.8 | +8.0 | −0.13 | 1.62 / 1.76 | 0.000 / 0.003 |
| | 30 | peak | 0.0 | +14.4 | +0.03 | 0.75 / 0.82 | 0.000 / 0.000 |
| | 50 | peak | +0.4 | +7.5 | −0.13 | 1.51 / 1.73 | 0.000 / 0.003 |

**Table S10. Round-window solute transport and acoustic exposure under TAWF playback.** One-dimensional advection-diffusion-clearance along the DELTA duct with the round-window concentration held at 1 and the streaming speed $(3/4)|v|^2/c$ from the computed basilar-membrane velocity, $c$ the traveling wave's local phase speed; with $c$ = 1500 m/s every streaming speed and Péclet number is about a thousandfold smaller. Péclet number: streaming speed times the TAWF spot width over the diffusion coefficient (AAV-sized particle, $D = 2.0 \times 10^{-11}$ $m^2/s$; dexamethasone $0.7 \times 10^{-9}$ $m^2/s$; clearance $1.5 \times 10^{-4}$ $s^{-1}$), continuous playback. By diffusion alone the AAV-sized particle reaches $1 \times 10^{-10}$ of the round-window concentration at 8.40 mm after 72 h, and dexamethasone 0.02. Exposure: each stimulus repeated 25 times per second for 10 min; every protocol lies below every ISO 1999 onset level of noise-induced threshold shift, and the acoustic power entering the ear under TAWF at 70 dB SPL ($4 \times 10^{-12}$ W) bounds the heating at $4 \times 10^{-10}$ K. AAV, adeno-associated virus; TAWF, Targeted Acoustic Wavefield Focusing.

| Stimulus at the basal target (8.40 mm) | Level (dB SPL) | Streaming at target, $c$ = phase speed (nm/s) | Péclet number at target, AAV | AAV at target after 24 h, against diffusion only | Dexamethasone at target after 24 h, against diffusion only | Exposure of a 10 min back-to-back session ($L_{Aeq}$ / $L_{EX,8h}$ / C-weighted peak) |
|---|---|---|---|---|---|---|
| TAWF | 30 | 0.29 | 0.005 | 1.0005 | 1.000 | 27.1 dB(A) / 10.3 dB(A) / 37.8 dB |
| | 50 | 0.95 | 0.090 | 1.034 | 1.001 | 47.1 dB(A) / 30.3 dB(A) / 57.8 dB |
| | 70 | 1.46 | 0.279 | 1.058 | 1.001 | 67.1 dB(A) / 50.3 dB(A) / 77.8 dB |

**Table S11. Imaging modalities for the human inner ear compared with Cochlear Wavefield Tomography.** Values for existing modalities from Batts et al. (*4*); 7 T MRI voxel size, acquisition time, nerve area, setting and context of use from Aphiwatthanasumet et al. (*5*), eight normal-hearing volunteers; dynamic μOCT from Schulz-Hildebrandt et al. (*7*) and Batts et al. (*4*); CWT values from this virtual clinical trial. The two 7 T MRI resolutions come from these two sources. Ears behind effusion and fixation are flagged as conductive in 968 of 1,000 cases (969 of 1,000 on a post hoc re-read with the tympanic reference plane fitted, which classifies the mechanism in 962 of 1,000 and the effusion grade in 431 of 432, and leaves 164 of 166 intact cochleae free of a lesion report under the conductive triage gate). Not reported, no value in the cited sources; ECochG, electrocochleography; OCT, optical coherence tomography; μOCT, micro-optical coherence tomography.

| Modality | Physical medium | Access and safety | Specimen | Resolution | Basilar membrane and sensory cells | Viability readout | Acquisition time and motion | Context of use |
| --- | --- | --- | --- | --- | --- | --- | --- | --- |
| **Photon-counting detector CT** | X-rays | Non-invasive | In situ | Pixel sizes 150 to 200 μm | Bony anatomy; no cellular-level resolution of the cochlea | None (structural) | Not reported | Not reported |
| **7 T MRI** | Static magnetic field and radiofrequency energy | Non-invasive; sparse clinical use; 7 T magnet with dielectric pads (18 × 18 cm) over both ears; static field and radiofrequency exposure | In situ or post-mortem | Isotropic voxels down to 0.26 mm (*5*); about 300 to 500 μm as summarized by Batts et al. (*4*) | Basilar membrane not visible; organ of Corti not distinguished; sensory cells not resolved; cochlear nerve cross-sectional area about 1.1 $mm^2$ in the internal auditory canal | None | 6 min 53 s to 14 min 47 s; head held still for the scan | Cochlear dimensions and nerve area for neuropathy and implant candidacy |
| **11.7 T MRI** | Static magnetic field and radiofrequency energy | Non-invasive; research use (fields above 7 T not used for the head in the US) | In situ or post-mortem | About 200 μm, 1 mm slices | Basilar membrane, Reissner's membrane and scala media | Not reported | Not reported | Not reported |
| **Synchrotron phase-contrast imaging** | Synchrotron X-rays | Whole temporal bone without drilling or decalcification; 10 to 50 cGy per scan | Fixed temporal bones | 10 μm | Cellular detail ex vivo | None (fixed tissue) | Not reported | Not reported |
| **Fluorescence microendoscopy** | Light (fluorescence) | Invasive; drilled temporal bone and otic capsule | In situ or ex vivo | About 1.3 to 3 μm | Subcellular fluorescence | Not reported | Not reported | Not reported |
| **μOCT and dynamic μOCT** | Broadband light (intracochlear μOCT); supercontinuum light, 600 to 1,000 nm (dynamic μOCT) | Invasive; drilled temporal bone or endoscopic probe through the round window membrane, probe inside the cochlea (intracochlear μOCT); otic capsule pierced with a 28-gauge needle, excised cochleae (dynamic μOCT); heat activates mechanotransduction, rapid imaging needed | Fixed temporal bones or freshly excised cochleae | 1 to 10 μm | Cellular structure; cells and spiral ganglion neurons visualized through a 600 μm endomicroscope in human cochleae (intracochlear μOCT); basilar membrane resolved in excised cochleae (dynamic μOCT) | Structure (intracochlear μOCT); intracellular motility, 0.4 to 5.1 Hz, and metabolic motion (dynamic μOCT) | Less than 1 to 10 min (intracochlear μOCT); as few as 6 frames over 375 ms per transition (dynamic μOCT) | Intracochlear imaging with paired endoscopy; research on excised tissue |
| **Cochlear Wavefield Tomography** | Acoustic pressure and particle velocity ($P$, $U$) | Non-invasive; ear-canal probe; acoustic stimulation at 25 dB SPL for imaging and 35 to 65 dB SPL for the compression ladder; no | Virtual clinical trial, six human temporal-bone anatomies | 55 to 68 μm two-point ceiling in the middle turn (120 to 149 μm base, 139 to 174 μm apex); 0.30 mm achieved two-point resolution (0.50 mm across anatomies); single lesions placed to 3 to 7 μm (Cramér- | Outer hair cells counted to 9 to 14 percent (narrow focal lesions on DELTA; 20 to 39 percent against the ear's own baseline across anatomies) and inner hair cells to 4 percent (noise-free, near-field round-window ECochG); lesion place, width and depth along the basilar membrane; 3D tonotopy; synapse loss separated from inner hair | Echo compression slope, median 0.100 (at most 0.190) active and 1.000 linear; a passive | 1 s per chirp; 3 to 4 s for the adaptive micro-burst loop; front-end drops corrupted frames (98.0 percent of | Ear-canal diagnosis, therapy |

| Modality | Physical medium | Access and safety | Specimen | Resolution | Basilar membrane and sensory cells | Viability readout | Acquisition time and motion | Context of use |
| --- | --- | --- | --- | --- | --- | --- | --- | --- |
| | | ionizing radiation, magnetic field or laser heat | | Rao bound 0.19 μm); half-width to within 1 to 5 μm | cell loss with electrocochleography | cochlea is separated by echo level | swallowing, 99.3 percent of seal leaks) | selection and implant fitting |

### Table S12. Outputs of Cochlear Wavefield Tomography and conventional otoacoustic emissions

| Readout | CWT output | Conventional OAE output | Basis |
| --- | --- | --- | --- |
| **Lesion place** | Lesion center and width in millimeters from the stapes, in the form "lesion at 14.2 mm, 0.35 mm wide" | Level in dB SPL per band | 3 to 7 µm median place error on the sealed bank with the patient's own anatomy, 24 to 48 µm across anatomies; lesion pairs separated 0.30 mm apart |
| **Cell counts** | Working outer and inner hair cells per millimeter in each tonotopic zone | Pass or refer | Absolute OHC and IHC cytometry from the cell map |
| **Audiogram** | Threshold in dB HL per frequency, in the form "23.5 dB HL at 4 kHz" | No threshold | 2.6 dB median error; the confidence band holds the true threshold in 15 of 16 held-out ears |
| **Tonotopic map** | Patient-specific 3D frequency-to-place map $\Delta f(x)$ at 0.079-octave precision; individual duct length (29.5 to 33.6 mm) | None; relies on population-average Greenwood equations | Traveling-wave group delay rising monotonically from 0.43 ms at 8 mm to 12.21 ms at 28 mm, and boundary phase gradients |
| **Two neighboring lesions** | Two adjacent lesions resolved as discrete spatial loci | One summed response | Pairs 0.30 mm apart separated on the sealed bank (0.50 mm across anatomies), against a two-point ceiling of 55 to 68 µm in the middle turn; back-projection on the same recordings separated no pair |
| **Viability** | Active compression slope of the echo growth | None | At most 0.190 dB/dB in active ears against exactly 1.000 for every linear replica, with 0 of 240 overlapping (120 active, 120 linear); a passive (dead) cochlea overlaps on slope (237 of 240 at 0.3 times the noise floor) and is identified by echo level (−103.0 against −23.2 dB) |
| **Focal lesion detection** | AUC 0.925, sensitivity 87.4 percent | TEOAE AUC 0.549, sensitivity 14.3 percent | 1,080 sealed ears; ΔAUC +0.376 (95% CI 0.336 to 0.414) |

**Table S13. Clinical translations of Cochlear Wavefield Tomography.** Virtual clinical trials on OpenEar human anatomies. Each row gives the translation, the physical variable, how it was tested, what was measured, the evidence it establishes and its clinical implication. ABR, auditory brainstem response; AP, action potential; BDNF, brain-derived neurotrophic factor; DPOAE, distortion-product otoacoustic emission; ECochG, electrocochleography; ICP, intracranial pressure; NT-3, neurotrophin-3.

| Translation | Physical variable | Methods | Results | Evidence | Clinical implication |
| --- | --- | --- | --- | --- | --- |
| ***Clinical otology and pharmacology*** | | | | | |
| **Zonal quantification of cochlear synaptopathy across tonotopic frequency bands** | Sensory and synaptic coupling, with electrical measurements | Class-selective loss of inner hair cell ribbon synapses (10 to 75 percent depletion) on OpenEar anatomies with intact outer and inner hair cells. Far-field ABR wave I, the compound action potential (AP N1), the cochlear microphonic and CWT reflection spectra were read. | Halving every ribbon synapse halved ABR wave I and AP N1 exactly, while the cochlear microphonic stayed unchanged. A 75 percent synapse loss cut wave I by 34 percent at the base and by only 8 percent at the apex. | Ear-canal measurements isolate ribbon-synapse deafferentation from hair-cell mechanics and quantify synaptic loss by tonotopic zone while the hair cells, and with them the audiogram, stay intact. | Enables in situ separation of synaptic loss by tonotopic zone in "hidden hearing loss" caused by chronic occupational noise, aging or persistent industrial background noise, establishing a quantitative endpoint for clinical trials of neurotrophin therapies (such as BDNF, NT-3). |
| **Patient-specific 3D tonotopic mapping, cochlear implant pitch-matching and detection of tonotopic dysmorphologies** | Traveling-wave phase-velocity dispersion, group delay (0.43 ms at 8 mm to 12.21 ms at 28 mm) and basilar membrane stiffness gradients | Ear-canal wavefield phase delays were measured against the canonical Greenwood prior ($A = 165.4$, $a = 2.1$, $k = 0.88$) across OpenEar anatomies with duct lengths of 29.50 to 33.58 mm, and benchmarked against blind donor-anatomy selection and modeled 1 mm basilar membrane stiffness anomalies. | The donor anatomy was identified in 25 of 25 ears without structural priors. Patient-specific deviations were extracted at 0.079-octave precision, with single lesions placed along the duct to a median 3 to 7 μm with the patient's own anatomy and 24 to 48 μm across anatomies. *Modeled 1 mm mechanical stiffness plateaus (tonotopic dead zones) interrupt continuous phase-gradient propagation and are detected.* | Ear-canal phase-gradient tracking personalizes the canonical Greenwood coordinate framework, replacing population averages with an empirical physical map of the living cochlear duct. | Reduces severe frequency-to-place mismatch in cochlear implant electrode selection and post-surgical fitting, restoring speech-in-noise and music perception. Measures individual tonotopic deviations, including mechanical frequency gaps (collagenopathies), objective *diplacusis dysharmonica* and hydrops-induced tonotopic warping, in patients with normal pure-tone thresholds. |
| **All-acoustic middle-ear differential and retrotympanic effusion rheometry** | Tympanic reference-plane ($\tau$) location, ossicular stiffness, and effusion inertial mass and viscoelastic damping | Joint tympanic plane fitting on 1,072 compound ears (post hoc re-read) and a sealed 130-ear five-specimen bank varying effusion mass (×5 to ×45) and damping (×2 to ×45) independently, without laser vibrometry. | Altered middle ears flagged in 969 of 1,000 (0 of 72 false flags), exact etiology in 962 of 1,000, effusion grade in 431 of 432, and 164 of 166 intact cochleae free of a lesion report under automated triage. Sealed bank: mass within 25% in 90 of 90 ($\rho = 0.943$), damping in 82 of 90 ($\rho = 0.943$), low and high damping in 30 of 30 and 30 of 30 (0 of 40 false calls). | Ear-canal wavefield inversion separates middle-ear etiology and quantifies effusion mass and viscoelastic damping without optical access. | Replaces subjective otoscopy and empirical middle-ear staging with non-invasive physical rheometry and pre-surgical conductive grading from a single ear-canal probe recording. |
| **Radiation-free third-window differential and endolymphatic hydrops staging** | Early time-domain (0 to 3 ms) intracochlear pressure release, stapedial pre-load, and late cochlear echo | 0.5 and 2.0 $mm^2$ windows tested against stapedial fixation, sensorineural loss and intact controls on DELTA (development) and held-out ZETA up to three times the probe noise (4 s exam, against the ear's own baseline); hydrops evaluated in 600 development draws on five other anatomies and 2,400 severity pairs. | Third windows identified in 40 of 40 (DELTA) and 20 of 20 (ZETA up to 1.83× noise; 19 of 20 at 3×) with 0 of 140 false window calls and the area order in 10 of 10. Hydrops identified in 600 of 600 draws under re-seating up to 1.5 mm, with severe and mild separated in 2,400 of 2,400. | Early time-domain shunting and stapedial boundary loading separate third-window defects and hydrops from ossicular fixation without ionizing radiation. | Enables point-of-care acoustic differentiation of canal dehiscence and endolymphatic hydrops from otosclerosis, avoiding diagnostic misattribution before middle-ear surgery. |
| ***Operational aerospace medicine and biopreservation*** | | | | | |
| **Radiation exposure of the cochlea** | Dose-dependent outer-hair-cell and electrocochleographic change | Six ears per specimen at stand-in doses of 0, 0.5, 1, 2 and 4 Gy on six anatomies; two dose readers fitted on DELTA's 50 ear-states and judged on the other five specimens against each ear's own 0 Gy state. | Lesion finding stays at 70 to 76 percent within 2 mm across 0 to 4 Gy (median place error 0.079 to 0.122 octave). The dose reader separates unexposed from 4 Gy cochleae (4 Gy read as 1.63 Gy by the full reader and 1.90 Gy by the ECochG reader), and intact ears register the exposure as focal answers (silent in 7 of 10 at 0 Gy, 1 of 10 at 2 and 4 Gy). | Development set, stand-in doses | Radiation surveillance of the cochlea in head-and-neck radiotherapy and spaceflight, read against each ear's own pre-exposure baseline. |

| Translation | Physical variable | Methods | Results | Evidence | Clinical implication |
| --- | --- | --- | --- | --- | --- |
| **Non-invasive intracranial pressure telemetry and SANS biomarker monitoring** | Boundary loading and stiffness | Stapes annular ligament stiffening (×1.0 to ×3.0) and perilymph hydrostatic loading (0 to 40 mmHg) were applied on OpenEar anatomies and on the full three-dimensional anatomical ear. Ear-canal phase tracking of the CWT returning wave (250 to 1,000 Hz) was benchmarked against 1 kHz DPOAE phase and laser umbo velocity. A blind rehearsal read 100 virtual crew members in both ears on five anatomies, with readers frozen on DELTA and each person calibrated on four tilt-table exams. | At the CWT probe noise floor (2σ, 13.3 s) the CWT returning-wave phase resolves a 0.16 percent change in annular ligament stiffness, against 3.2 percent for the 1 kHz DPOAE phase, a 21-fold finer estimate; through a 4° per mmHg reference slope both come to under 0.01 mmHg. On the full three-dimensional ear the umbo rotates 0.41° per mmHg, and the pressure estimate is unchanged by a cochlear lesion (0.406 and 0.412° per mmHg, intact and lesioned). Tilt-calibrated stapedial tracking recovers ICP changes to 1.49 mmHg mean absolute error (0.53 mmHg on the development arm with both ears read apart and averaged; 0.43 to 1.41 mmHg across aqueduct gains of 0.4 to 1.0); the Earth day-night cycle is detected in 97.0% of persons at 5% false flags (+5.93 against +6.45 mmHg true); countermeasure drops are read down to 1.50 mmHg in 80% of persons; a sustained 3.0 mmHg rise is detected in 89% of persons by flight day 7. Engine values are the upper bound of the incompressible round-window model; three-dimensional anchor with a compliant round window, 3.78 mmHg, limits about ±9 mmHg. | Ear-canal phase tracking of the CWT returning wave provides an objective, non-invasive surrogate of intracranial pressure, 21 times finer than distortion-product otoacoustic emissions and unaffected by sensory lesions. | Provides a radiation-free stapedial pressure readout for the first-in-human feasibility study. Its target populations are astronauts at risk of spaceflight-associated neuro-ocular syndrome (SANS) and terrestrial patients with hydrocephalus or idiopathic intracranial hypertension (IIH), as a non-invasive alternative to lumbar puncture. |
| **Spaceflight perilymph hypertension against apical outer hair cell loss** | Boundary loading and stiffness | Coupled middle-ear and active cochlear models on six OpenEar anatomies (coarse builds). Condition A: perilymph hydrostatic hypertension stiffening the annular ligament across a grid of stiffness factors. Condition B: apical outer hair cell loss (24 and 28 mm, half-width 3 mm, loss 0.3 and 0.6). The audiogram was computed at every grid point. | Apical outer hair cell losses raise thresholds by 5 to 16 dB at 250 to 1,000 Hz. For 14 of 24 such losses, an annular-ligament stiffening of ×2.51 to ×6.36 (42.9 to 72.8 mmHg at an aqueduct gain of 0.6) gives the same shift there, and 10 lie beyond the tested grid. In the noise-free model the matched pairs differ by 0.39 to 1.35 dB at 2 kHz, 0.27 to 0.87 dB at 4 kHz, 0.06 to 0.28 dB at 8 kHz and 0.20 to 0.69 dB at the eardrum, which the outer hair cell loss leaves unchanged; separating them on one exam is not tested. | Perilymphatic hydrostatic hypertension loading the stapes annular ligament and sensorineural apical hair-cell loss give matching low-frequency shifts that differ by at most 1.35 dB elsewhere in the noise-free model; separating them on one exam is not tested. | Tests whether a stapedial-loading change or an apical outer hair cell loss explains low-frequency threshold shifts in astronauts; in the noise-free model the two differ by 0.06 to 1.35 dB at 2 to 8 kHz and 0.20 to 0.69 dB at the eardrum, and separating them on one exam is not tested. |
| **Real-time, non-destructive electromotility monitoring during cryoprotectant perfusion and washout** | Active mechanical gain | Graded perilymphatic perfusion of a cryoprotective agent (DMSO-like formulation, 0 to 15 percent v/v) and washout were modeled in the active cochlea. The viability compression slope (0.087 in the healthy ear of this series, 1.000 with the motors silenced) and the cochlear microphonic (CM) at 1, 2 and 4 kHz were measured with 3 to 4 s CWT bursts during perfusion and washout. | The compression slope tracks concentration monotonically (0.087 at 0 percent, 0.149 at 2 percent, 0.621 at 5 percent, 1.000 at 10 and 15 percent). After washout from 5 percent the ear returns exactly to baseline (slope 0.087, CM 1.00/1.00/1.00). After washout from 15 percent the slope stays at 0.376 and the CM at 0.70/0.64/0.58, marking permanent hair-bundle loss. | High-speed acoustic wavefield measurements differentiate reversible outer hair cell motor silencing from permanent hair-bundle loss during cryoprotectant loading. | Provides the first non-destructive, real-time viability assay for organ-banking protocols and cryopreservation pipelines, enabling biostasis researchers to titrate cryoprotective agent loading and rewarming protocols on intact hearing organs without specimen destruction. |
| ***Frontier physics and biotechnology*** | | | | | |
| **High-resolution estimation of labyrinthine fluid viscosity from the frequency of a spontaneous cochlear limit cycle** | Fluid dissipation and oscillator dynamics | A spontaneous otoacoustic emission limit cycle at 2561.6 Hz was tracked while perilymph viscosity was stepped from ×0.98 to ×1.02. Each virtual ear was recorded for 1 s at the modeled noise floor of the CWT probe and analyzed by spectral line tracking. | The limit cycle was a single spectral line at 23.47 dB SPL, with the next peak 31 to 32 dB lower and drift of at most 0.006 Hz. Its frequency fell monotonically by 0.0505 Hz per 1 percent increase in viscosity (+0.100 Hz at ×0.98 to −0.100 Hz at ×1.02). Viscosity changes of 0.19 percent were resolved at 1× the CWT probe noise floor. Perilymph density shifts the same oscillator 31-fold more strongly (−1.56 Hz per 1 percent, resolving 0.0061 percent of density), so one line reads density and viscosity together. | Tracking the frequency of an autonomous cochlear limit cycle estimates perilymph viscosity non-invasively to 0.19 percent from 1 s of listening. | Acts as a non-invasive physical characterization of the labyrinthine fluid. Changes in perilymph protein content, inflammatory exudate or cellular debris associated with labyrinthitis, acoustic neuromas or blood-labyrinth barrier breakdown can be tracked over time without invasive surgical fluid aspiration. |

### Table S14. Main readouts of Cochlear Wavefield Tomography

| Structural (geometry and mechanics) | Functional (what the tissue is doing) |
| --- | --- |
| Cochlear duct length, individual 3D tonotopic coordinates and basilar membrane mechanical stiffness continuity (detecting tonotopic dead zones) | Outer-hair-cell amplification, mapped along the basilar membrane |
| Lesion center to a median 3 to 7 µm and half-width to within 1 to 5 µm; lesion pairs separated 0.30 mm apart | Inner-hair-cell and synaptic function, through ECochG |
| Boundary stiffness and effusion rheometry: eardrum, stapes ligament (962 of 1,000 etiology, post hoc), ICP load, hydrops pre-load (600 of 600, development), and independent effusion mass (90 of 90) and damping (82 of 90, $\rho = 0.943$) | The audiogram computed from the cell map (2.6 dB) |
| Third-window area: 0.5 and 2.0 $mm^2$ defects detected against the ear's baseline in 20 of 20 held-out ears (0 of 140 false calls) and ordered by size in 10 of 10 across noise levels | Efferent reflex state, viability from the echo growth slope |
| Fusion CWT-CT radiological overlay of cellular damage and 3D tonotopy onto clinical CT and CBCT DICOM volumes (0.11 to 0.24 mm coordinate transfer budget; median Dice 0.944 on clinical CT) | Patient-specific Greenwood calibration and pitch mapping for cochlear implant fitting |

**Table S15. Translational implications of Cochlear Wavefield Tomography.** Certainty. Proven in the virtual trial: verified on the platform under clinical noise conditions. Direct physical implication: rests on physics already shown; awaits human recordings. Model-based: the result depends on the model's own thresholds, mappings or development data. Evidence from results comes from the virtual clinical trial benchmarks. ABR, auditory brainstem response; AUC, area under the receiver operating characteristic curve; DPOAE, distortion-product otoacoustic emission; ECochG, electrocochleography; ICP, intracranial pressure; IHC, inner hair cell; LROC, localization receiver operating characteristic; OHC, outer hair cell; TEOAE, transient-evoked otoacoustic emission.

| Domain | Possible clinical application | Readout | Literature evidence | Evidence from results | Certainty | Clinical implication |
| --- | --- | --- | --- | --- | --- | --- |
| **1. Accepted physics** | Intracranial pressure monitoring | Stapes boundary stiffness and its phase shift, isolated from eardrum stiffness | Raised ICP stiffens the stapes annular ligament (*186*) and shifts DPOAE phase by about 4° per mmHg at $2f_1 - f_2 = 800$ Hz (*168*) | Stapes stiffness separated from eardrum stiffness | Direct physical implication; model-based | CWT isolates stapes boundary stiffness; across 100 virtual crew members read blind in both ears, tilt-calibrated stapedial tracking recovers intracranial pressure changes to a mean absolute error of 1.49 mmHg (0.53 mmHg on the development arm with both ears read apart and averaged; upper bound of the incompressible round-window model; three-dimensional anchor with a compliant round window, 3.78 mmHg, limits about ±9 mmHg) |
| | Otosclerosis vs. tympanosclerosis | Stapes annular-ligament fixation separated from eardrum stiffening | Fixation and eardrum stiffening are conflated without a middle-ear measurement | rms cochlear impedance error 93.0% without middle-ear deconvolution, 0.3% with eardrum velocity (14 development ears); probe-alone plane-fitted readout (post hoc) flags 969 of 1,000 altered middle ears (0 of 72 normal), identifies exact etiology in 962 of 1,000, grades fluid in 431 of 432, and on the sealed five-specimen bank separates effusion mass (90 of 90) and damping (82 of 90, ρ = 0.943), with 164 of 166 intact cochleae silent under automated triage | Direct physical implication; model-based | Stapes fixation is separated from eardrum stiffening, with the rms cochlear impedance error reduced from 93.0% to 0.3%; the cochlea is reported in the same scan; third window against the ear's baseline in 40 of 40 (DELTA, development) and 20 of 20 (held-out ZETA, up to 1.83× the noise floor), 0 of 140 false calls, area order 10 of 10 |
| | Pre-stapedectomy assessment | Fixation diagnosis plus the state of the underlying cochlea in one scan | Surgery for otosclerosis is planned without a measure of the cochlea behind the fixed stapes | Stapes fixation separated from eardrum stiffening (rms cochlear impedance error 0.3%) | Direct physical implication | One scan gives the fixation diagnosis and the cochlear state before stapedectomy; awaits human recordings |

| Domain | Possible clinical application | Readout | Literature evidence | Evidence from results | Certainty | Clinical implication |
|---|---|---|---|---|---|---|
| | Compound middle-ear disease | Middle-ear state and cochlear lesions behind stiffening plus effusion | Conductive loss attenuates emissions in both directions | Middle-ear state within 10% in 12 of 15 compound states; lesions found in 39 to 43 of 48 (compound read; 39 to 45 plain) behind normal, stiff-eardrum and stiff-ligament middle ears, 5 to 30 of 48 behind effusion and 4 of 40 to 22 of 48 behind fixation (compound read); probe-alone plane-fitted readout (post hoc) flags 969 of 1,000 altered middle ears (0 of 72 normal), identifies exact etiology in 962 of 1,000, grades fluid in 431 of 432, and on the sealed five-specimen bank separates effusion mass (90 of 90) and damping (82 of 90, $\rho = 0.943$), with 164 of 166 intact cochleae silent under automated triage | Proven in the virtual trial | Cochlear lesions are localized behind combined stiffening and effusion |
| **2. Physiological dynamics** | Cardiovascular pulsatility | Heartbeat modulation of basilar-membrane mass, separated from lesion signal | The heartbeat frequency-modulates spontaneous emissions, inferred by simulation as a 10 to 100 ppm change in basilar-membrane mass (*187*) | Heartbeat and breathing: 34 to 35 of 36 lesions found (35 of 36 held still); posture ×8: 29 of 36; cardiac pulse telemetry (56 virtual patients, 14 bones, post hoc): 1% stiffness pulse in 92.9%, 0.005 intracochlear gain pulse in 100% (0.002 in 92.9%), 0 of 56 false calls in each of five non-pulsing controls | Proven in the virtual trial | CWT is robust to heartbeat and breathing |
| | Medial olivocochlear (MOC) reflex kinetics | Fast effect (damping and active gain, phase lead, about 70 ms) separated from slow effect (stiffness, phase lag); neural latency separated from effector kinetics | MOC fast and slow effects alter damping and stiffness with opposite phase signs (*188*); fast and medium onset components with time constants of about 70 ms and 330 ms (*189*) | Interleaved level ladder recovers 22 of 24 lesions in development and 42 of 48 under a hyperactive reflex on the sealed bank (5 of 12 intact ears silent against 8 of 12 with the reflex off); two-component timing from the canal response is read with a latency error of 25 ms and a fast time-constant error of 86 percent, against a reflex contrast of about 0.01 dB (diagnosis after scoring) | Direct physical implication; model-based | Interleaved level ladders stabilize cochlear tomography against efferent suppression (42 of 48 lesions); within a 60 s exam the reflex changes the canal response by about 0.01 dB and fast-only changes read as slow in 40 percent, so fast-versus-slow efferent kinetic profiling requires dedicated suppression paradigms beyond passive canal monitoring |
| **3. New capabilities** | Spatial OHC mapping and cytometry | Place, width, survival depth and counts of outer hair cells along the partition | No non-invasive spatial measure of OHC state exists | Lesion place to a median 3 to 7 µm; half-width within 1 to 5 µm; pairs separated 0.30 mm apart; OHC count error 9 to 14% for narrow focal lesions (DELTA; 20 to 39% against the ear's own baseline across anatomies) | Proven in the virtual trial | Sub-millimeter tomography of the organ of Corti under clinical noise conditions |

| Domain | Possible clinical application | Readout | Literature evidence | Evidence from results | Certainty | Clinical implication |
| --- | --- | --- | --- | --- | --- | --- |
| | Hidden hearing loss (synaptopathy) by subtraction | OHC map subtracted from ECochG, ABR or audiogram; the residual is IHC and synapse loss | Pure synaptopathy leaves cochlear mechanics normal; no direct mechanical signature | IHC count error 4% (2.5 to 4.2 cells) with noise-free near-field round-window ECochG; 100% (89.9 cells) at 5% single-presentation noise; ear-canal electrode at 4,000 sweeps of 5 µV, median 5.5 cells per lesion (matched anatomy; 28 to 102 cells across anatomies); synapse-loss zones: 90% of 2 mm basal and 67% of middle-turn zones found at 1,000 sweeps with a per-place reader fixed before the sealed draw (0.24 mm median error, against 20% and 0% for clicks), 52% from the ear canal at 16,000 sweeps | Proven in the virtual trial | Synaptopathy is separated by subtraction: healthy OHCs on the CWT map, residual IHC count error of 4% after noise-free round-window ECochG |
| | Metabolic (strial) vs. sensory presbycusis | Diffuse gain loss over an intact scattering lattice vs. focal cell death | Audiometry does not separate metabolic from sensory loss | 96 of 108 lost-cell cases classified correctly; against the ear's own baseline the strial factor is read to a median 0.004, and a strial drop is told from an operating-point shift at 58 percent balanced accuracy; without electrical confirmation, an outer-hair-cell loss with identical mechanics by construction is called strial in 240 of 400 draws; post hoc, strial 377 of 400 (94.3%) and OHC loss 368 of 400 (92.0%) separated with round-window ECochG (374 and 372 combined; 264 and 265 single-visit ear-canal); hydrops pre-load 600 of 600 (development, five other anatomies) and severe against mild hydrops 2,400 of 2,400 | Proven in the virtual trial | Ears with cell death are separated from ears with strial metabolic failure |
| | Pre-symptomatic ototoxicity (cisplatin, aminoglycosides) | Diffuse OHC loss, and hair-bundle stiffening before cell death | Neomycin raises hair-bundle stiffness 1.5 to 2.0-fold in vitro (*190*) | 100% of 150 ears with 2% diffuse OHC loss detected with the mid-band chirp at 45 to 55 dB SPL (150 sham ears); bundle stiffening not yet tested | Proven in the virtual trial | Diffuse loss of 2% of OHCs is detected at the noise floor in a 3 to 4 s scan, before any threshold shift; bundle stiffening before cell death is not yet tested |
| **4. Clinical and biopharmaceutical use** | Objective audiogram | Thresholds computed from the cellular map | Audiometry saturates after early cell loss | Median error 1.8 dB from the true map across all 16 lesions (1.7 dB on the coarse subset), 2.6 dB end to end | Direct physical implication; model-based | Behavioral thresholds are predicted from the cellular map to within 1.7 to 2.6 dB, without a patient response |
| | Cochlear implant selection and programming | Map of surviving cells and individual tonotopic coordinates | Electrode choice and frequency maps rely on population averages | Lesion place to 3 to 7 µm (24 to 48 µm across anatomies); pairs separated 0.30 mm apart; peak long-array pitch-map error from a median 8.1 to 1.9 semitones with the duct length read from sound | Direct physical implication | A map of surviving cells with lesions placed to micrometers and separated 0.30 mm apart informs electrode length choice |

| **Domain** | **Possible clinical application** | **Readout** | **Literature evidence** | **Evidence from results** | **Certainty** | **Clinical implication** |
| --- | --- | --- | --- | --- | --- | --- |
| | Post-implantation trauma mapping | Cell loss along the partition after electrode insertion, without radiation | Insertion trauma is assessed by postoperative CT, which does not show cell loss | Lesion place 3 to 7 µm; half-width within 1 to 5 µm | Direct physical implication | The same map, repeated after surgery, shows cell loss from electrode insertion without radiation; awaits human recordings |
| | Newborn and population screening | Detection plus localization | Otoacoustic emissions give band-wise present or absent | AUC 0.871 vs. 0.777 for DPOAE and 0.719 for TEOAE against lesion truth; LROC 0.786 vs. 0.766 and 0.725 | Proven in the virtual trial; direct physical implication | Superior to DPOAE and TEOAE in detection and localization. Use in newborn and population screening awaits human recordings |
| | Occupational and military noise | Serial scans against the ear's own baseline | Audiometry detects noise damage only after a permanent threshold shift | Every changed session flagged (24 of 24), no unchanged one (0 of 108) | Proven in the virtual trial | A change between visits is flagged against the ear's own earlier recording |
| | Gene therapy and regeneration endpoints | Counts of surviving cells and spatial boundaries of repair | Pure-tone averages cannot quantify local repair | OHC count error 9 to 14% for narrow focal lesions (DELTA; 20 to 39% against the ear's own baseline across anatomies); half-width within 1 to 5 µm | Direct physical implication | Cell counts (9 to 14% error) and lesion half-widths (within 1 to 5 µm) serve as the endpoint showing that a regenerative therapy restored cells |
| | Trial stratification | Metabolic vs. cellular phenotype at enrollment | Trials enroll by audiogram, not by cellular phenotype | 96 of 108 lost-cell cases classified correctly | Proven in the virtual trial | Ears are assigned to metabolic or cellular phenotypes before enrollment |
| | Otoprotectant dose titration | Early cellular stress during treatment | Ototoxic damage is detected only after threshold loss | 2% diffuse OHC loss detected; scan time 3 to 4 s | Direct physical implication | Early detection during treatment allows the dose or the otoprotectant to be adjusted; awaits human recordings |

**Table S16. Virtual-trial-derived clinical operating envelope, triage thresholds and readout interpretation rules for the planned first-in-human feasibility study.** Clinically actionable operating boundaries, triage thresholds and readout safeguards derived from the sealed virtual clinical trial cohorts, for the planned first-in-human feasibility study. ABR, auditory brainstem response; CT, computed tomography; ECochG, electrocochleography.

| Clinical or operational domain | Virtual-trial quantitative basis | Operational triage or interpretation rule |
| --- | --- | --- |
| **Middle-ear status and conductive attenuation** | Normal, stiffened-eardrum and stiffened-ligament middle ears: 39 to 43 of 48 lesions detected; 10 dB fixation and effusion: 22 and 30 of 48; 20 dB: 10 and 15 of 48; 30 dB: 4 of 40 and 5 of 48; the compound readout flags 968 of 1,000 altered middle ears and 0 of 72 normal ones; on a post hoc re-read with the tympanic reference plane fitted, 969 of 1,000 flagged (0 of 72 normal), mechanism exact in 962 of 1,000, effusion grade in 431 of 432, and 164 of 166 intact cochleae (98.8%) free of a lesion report under the conductive triage gate | Proceed with two-pass wideband tympanometry equalization for normal tympanograms, stiffened eardrums or conductive attenuation below 20 dB; defer cochlear tomography until middle-ear treatment or effusion clearance for conductive loss of 20 dB or more, or effusion |
| **Tympanic integrity and instrumentation sequence** | Holes of 0.10, 0.21 and 0.36 mm tested: micro-punctures of 0.10 to 0.21 mm and a sealed anteroinferior instrument preserve same-model localization (8.7 µm median error, 60 of 60 pairs split, 0 of 48 false detections); a 0.36 mm perforation or a 0.5 mg floating load lies outside the sealed acoustic operating window; wideband tympanometry through an instrumented eardrum needs a seal gap of 2 µm or less (5 µm shifts the tympanometric peak by 153 daPa) | Run wideband tympanometry, CWT and ear-canal ECochG first on the intact, closed ear, before transtympanic electrode placement or myringotomy; an open perforation or ventilation tube is imaged after healing |
| **Frequency and cochlear-region operating bands** | The broadband session covers 8.0 to 24.5 mm; the pre-emphasized basal chirp detects 11 of 11 basal lesions against baseline; the apex-band chirp (214 to 764 Hz) finds 93 of 94 apical single lesions (median 5 µm) and separates 13 of 14 apical pairs 0.30 mm apart at 25 dB SPL, and at the clinical 45 dB SPL apex setting of the dispatcher (model error at or below 0.03) the center information bound falls to 12.1 µm at 4 s and 3.8 µm at 64 s; with the individual CT duct length, passive listening places 129 of 149 ringing lesions within 100 µm (median 23.9 µm), against 818 µm without it | Single-visit cross-sectional mapping covers the standard session band; the basal turn (0 to 11 mm, above 4 kHz) is read longitudinally against a baseline, or by limit-cycle tracking for steep cliffs; the deep apex (20 to 28 mm) uses the apex-band protocol |
| **Spatial resolution and unresolved lesion complexes** | Middle-turn pairs 0.30 mm apart separated in 16 of 18 reads after 4 s and 18 of 18 after 64 s with the patient's own model; 85 percent of reads after 64 s across 32 builds with each true length; 0.50 mm across anatomies (6 of 6 reads); pairs 0.20 mm apart in 2 of 10 and 5 of 10 | Report defects closer than the regional reporting threshold (0.20 mm in the middle turn; achieved two-point resolution 0.30 mm) as one unresolved lesion complex with total extent and cumulative cell loss |
| **Acoustic shadowing behind basal lesions** | The exact low-rank Woodbury inversion accounts for multiple internal reflections and upstream wavefield attenuation, verified against direct inversion to $10^{-15}$ | Annotate lower-frequency zones apical to a strong basal lesion as possibly shadowed |
| **Phenotype signatures and longitudinal confirmation** | Outer-hair-cell loss: growth slope from at most 0.190 dB/dB in active ears to 1.000 dB/dB with the motors silenced, echo −23.2 against −103.0 dB in a passive cochlea; half the inner hair cells lost: summating potential halved, microphonic within 0.4 dB; half the synaptic ribbons lost: action potential halved, hair-cell potentials unchanged; stiffened scar: echo 9.05 dB louder; strial factor to a median 0.004 against baseline, 58 percent single-visit balanced accuracy | Confirm diffuse strial decline across two visits against the ear's baseline; use multi-sweep averaging (4,000 sweeps at 5 µV) and matched anatomy or baseline for inner-hair-cell cytometry |
| **Cochlear-implant route compatibility** | Implanted temporal bone H11: 74 of 84 lesions detected after implantation against 75 of 84 before, cochlear impedance changed by at most 0.5 percent; DELTA with a 0.5 mm array: a sustained 30 dB SPL contact emission about 50 dB above probe noise at 15 mm in the default tuning ($k = 1.00$; at $k = 0.94$ the tone persists at 10 to 12.5 mm), array presence 6.7 to 22.9 dB above noise within 1 s | Pre-operative CWT with CT fusion for every route; passive intra-operative monitoring for routes that keep the canal and eardrum sealed (such as mastoidectomy with posterior tympanotomy, without pressure sweeps while the mastoid is open); transcanal drum-elevation routes are imaged before surgery and after healing |
| **Dispatcher routing and probe levels** | Passive listening routes sustained ringers to CT-scaled place localization (129 of 149 within 100 µm, median 23.9 µm); the middle turn is read with a 25 dB SPL broadband chirp (center information bound 1.9 to 3.2 µm); the apex with a 45 dB SPL apex-band chirp (model error at or below 0.03; bound 12.1 µm at 4 s and 3.8 µm at 64 s against 116 and 29 µm at 25 dB); first visits with the 70 dB SPL suppressor-tone eraser. Sealed bank D: 127 of 190 cross-model ears and 32 of 38 same-model ears right | Run the dispatcher: listen first, then baseline chirps at 25 dB (middle turn) and 45 dB SPL (apex), and the eraser for first visits |
| **Anatomical calibration and CT use** | Same-model tier (patient's own model or specimen operator): 3 to 7 µm, 0.30 mm pairs, 84.2 percent of ears right; cross-model tier: 24 to 48 µm, 0.50 mm pairs, 66.8 percent right, the 25 Hz bone fine structure of the specimen setting the mismatch (0.6 to 1.3) that the $\varepsilon = 0.20$ fit absorbs as a 26 to 97 µm place shift; clinical CT supplies the cochlear duct length (23.9 µm against 818 µm for listening); lumen segmentation finer than 125 µm cone-beam CT is the spec for a patient-specific operator | Supply the CT duct length for listening and Fusion CWT-CT; use the reference operator across anatomies |

| Clinical or operational domain | Virtual-trial quantitative basis | Operational triage or interpretation rule |
| --- | --- | --- |
| **First-visit eraser envelope** | Baseline ears: intact ears silent in 20 of 20 cross-model and 4 of 4 same-model; singles right in 60 of 70 against 18 of 70 for the frozen reader (cross-model) and 14 of 14 against 5 of 14 (same-model). First visits: 26 of 45 cross-model and 8 of 9 same-model singles right where the frozen reader reads none, 12 of 20 cross-model intact ears silent; found middle-turn lesions placed to a median 31.7 µm across anatomies and 6.4 µm on the reference anatomy (sealed bank C) | Use the eraser for first visits; confirm a focal first-visit answer against a baseline visit |
| **Ringing-ear and solver envelope** | Single ringing lesions: passive listening (129 of 149 within 100 µm); ringing pairs, ringing scars and continuous 2 to 4 mm smooth losses are classed as unresolved or refused rather than force-fitted by linear scattering (D1 reads 8 of 25 cross-model pairs and 1 of 10 smooth losses); the exact reader carries a model-error weight $\varepsilon$ of 0.04 (same-model) to 0.20 (cross-model), and refuses localization at three times the noise floor | Report ringing pairs and smooth losses as unresolved lesion complexes; keep the $\varepsilon$ weight active |
| **Safe refusal and perturbation envelope** | The reader chooses among no lesion, one lesion, one stiffened lesion and two lesions by a Bayesian information penalty and withholds localization when the residual exceeds its noise-whitened bound; the first-visit eraser holds within one ear of its unperturbed arm in 8 of 12 model-mismatch arms (7 to 8 of 10 lesions, at most 1 stray in 5 intact ears) and refuses to localize at three times the noise floor; a compression slope of 0.5, knees 6 dB higher or poles sharpened to 0.94 raise strays to 3 to 4 of 5 | Treat a withheld localization as no localization; calibrate the compression slope near 0.3 to 0.4 and the knee within 6 dB below baseline for first-visit reads |
| **Diagnostic scope boundary** | Outer-hair-cell loss alone moves ABR wave V by 99 to 354 µs in noise-free simulation; CWT reconstructs middle-ear transfer and the peripheral cochlear and synaptic state | Scope inference to the middle ear and peripheral cochlea; read alongside otoscopy, behavioral audiometry when obtainable, and neuroimaging for retrocochlear evaluation |

**Table S17. CWT in cochlear implantation, with new capabilities, surgical consequences and quantitative evidence.** Results of the blinded virtual clinical trial. H11 is a human temporal bone implanted with a 49-LED optical cochlear implant and imaged by synchrotron CT at 12.37 µm. From this scan CWT-Auris built two ears on one mesh, without and with the scanned implant carrier in scala tympani; the carrier follows the scanned strip within 0.19 mm and stays at least 0.09 mm from the scala wall. The CWT Reader Engine, fixed on the DELTA reference anatomy, read both ears (rows 1 and 3). Electrode contact (row 2) and array detection (row 4) are modeled with a cylindrical array of 0.5 mm diameter in scala tympani of the DELTA anatomy; emission and array levels are measured at the CWT probe, and the array signal at 55 dB SPL. Rows 5 and 6 come from the eight OpenEar cochleae and the six anatomies of CWT-Auris, and row 7 from 22 paired clinical CT and micro-CT human temporal bones. Abbreviations: CT, computed tomography; SPL, sound pressure level.

| Findings | Implications for cochlear implantation | Evidence |
| --- | --- | --- |
| **CWT detects hair-cell damage even after a cochlear implant has been inserted.** | Postoperative monitoring of cochlear injury and residual hearing. The implanted array does not prevent CWT from detecting abnormalities in the surrounding cochlea. | H11, the synchrotron-imaged implanted temporal bone. Lesion detection: 75/84 before versus 74/84 after implantation. Cochlear impedance changes by at most 0.5%. |
| **Contact between an implant and the basilar membrane generates a spontaneous otoacoustic emission.** | Intraoperative detection of electrode contact. A new candidate physiological signal for identifying potentially traumatic contact during insertion. | DELTA anatomy with a 0.5 mm intracochlear array. Simulated contact produces a sustained 30 dB SPL emission, approximately 50 dB above probe noise at 15 mm. Emissions also occur at 9 and 22 mm, with lower amplitudes. |
| **CWT detects cochlear implantation trauma that CT cannot visualize.** | Identify sensory-cell injury and basilar-membrane damage, rather than assessing electrode position alone. | H11 with its scanned optical implant. 10% hair-cell loss: 12/12 detections. A 20% stiffness increase: 11/12 to 12/12. A 5% increase: 0/12. |
| **The intracochlear electrode array is detectable from the ear canal using sound alone.** | Acoustic monitoring of implant insertion without ionizing radiation. The array itself becomes an observable intracochlear structure. | DELTA anatomy with a 0.5 mm intracochlear array. Array presence exceeds probe noise by 6.7 to 22.9 dB within 1 s. Micrometer-scale localization is theoretically predicted after longer averaging, not yet demonstrated. |
| **Measuring cochlear diameter on CT does not reliably predict the length needed for electrode selection.** | Selecting electrode arrays requires more than one basal CT measurement. In the tested cochleae, the conventional diameter-based estimate performed worse than simply assuming an average cochlear length. | 2.38 mm prediction error using diameter A versus 2.21 mm using the population mean, across eight cochleae. |
| **The same electrode position can stimulate different frequency regions in different patients.** | Individualized implant programming. A fixed frequency allocation ignores differences in cochlear length, potentially placing stimulation away from the intended tonotopic region. | Across six anatomies, modeled frequency-place differences reach 2.81 mm at 1 kHz and 1.11 octaves at 250 Hz. |
| **Cochlear damage maps can be positioned within the anatomical framework of a clinical CT scan.** | Future CT images combining cochlear anatomy, sensory damage and electrode position. This would allow functional abnormalities to be related directly to surgical anatomy. | Clinical CT versus micro-CT: Dice 0.944 across 22 bones. Calculated coordinate uncertainty: 0.11 to 0.24 mm, increasing to 0.39 to 1.86 mm with diameter-based length error. |

**Table S18. Comparative architecture, biological fidelity and credibility assessment of computational models of the human cochlea and ear.** Representative computational models of the human cochlea and ear, compared with CWT-Auris and the CWT Reader Engine of Cochlear Wavefield Tomography. Entries for each published model follow that paper's own description. A search of 42 candidate models (1999 to November 2026) found two separate families: passive three-dimensional finite-element ears from human imaging, ending at basilar-membrane motion (most complete, Jiang et al. (*77*)), and active time-domain signal chains on idealized one-dimensional cochleae, ending at the auditory nerve or brainstem (widest span, Tichacek et al. (*71*)). CWT-Auris is the first to unify them. Abbreviations: ABR, auditory brainstem response; CT, computed tomography; EFR, envelope-following response; GPU, graphics processing unit; NRMSE, normalized root-mean-square error; TIMIT, the TIMIT speech corpus.

| Dimension | 1D transmission-line periphery model | Deep-learning forward surrogate | Passive 3D fluid-structure model | Blast-transmission models | Structural-lesion model | Cochlear Wavefield Tomography (this study) |
| --- | --- | --- | --- | --- | --- | --- |
| **Representative studies** | Verhulst et al. 2018 (*62*); benchmarked in Osses Vecchi et al. 2022 (*191*); outer ear to nerve, Tichacek et al. 2023 (*71*) | CoNNear, Baby et al. 2021 (*72*) | Adibi et al. 2025 (*73*) | Brown et al. 2021; Bradshaw et al. 2023, 2025; Jiang et al. 2025 (*74-77*) | Liang et al. 2024 (*78*) | Hadj-Allal et al. 2026 |
| **Model class** | Forward mixed functional and biophysical model of the periphery, cochlea to brainstem | Real-time convolutional neural-network surrogate of the Verhulst transmission-line model | Forward passive three-dimensional acoustic-fluid-structure interaction model | Forward transient fluid-structure model of blast transmission with derived injury indicators | Forward acoustic-structure model of structural cochlear lesions | **First end-to-end, anatomically authentic digital twin of the complete human auditory apparatus with an independent CWT Reader Engine** |
| **Anatomical substrate** | 1D nonlinear transmission line, 1,000 Greenwood-spaced sections | 201 basilar-membrane outputs (0.1 to 12 kHz) subsampled from the transmission line | Parametric spiral of about 2.5 turns built from literature dimensions | One human temporal bone reconstructed from histological sections; organ of Corti sub-model from literature dimensions (2025) | One fresh human ear specimen imaged by synchrotron-radiation CT (1.0 × 1.0 × 0.75 mm voxels) | **Derived on one OpenEar donor, validated zero-shot on five held-out OpenEar donors, externally verified on 27 further human temporal bones** (BETA and THETA at their measured sizes, a synchrotron-imaged cochlea, an implanted temporal bone and 23 with paired clinical CT and micro-CT) |
| **Tissue source and fidelity** | Canonical parameters; no anatomy | No anatomy | Literature-derived geometry; no imaging | Histological cross-sections of one temporal bone | Synchrotron CT segmentation; no organ of Corti, Reissner's membrane or scala media | **Chemically fixed, vacuum-embedded cone-beam CT coregistered with optical micro-slicing** (0.034 to 0.090 mm reconstruction error; no decalcification shrinkage) |
| **Anatomical variation** | One normal-hearing parameter set, made hearing-impaired by parameter changes | One normal-hearing parameter set; trained on TIMIT at 70 dB SPL | One geometry; material stiffness varied by ±20 percent | One temporal bone | One specimen | **17,768 virtual ears**; basilar-membrane lengths 29.50 to 33.58 mm |
| **Cochlear fluid** | Longitudinal acoustic mass per section | Learned encoder representation | Viscous Navier-Stokes perilymph with arbitrary Lagrangian-Eulerian coupling; Galerkin finite elements (about 150,000 elements) | Two-way transient fluid-structure coupling (ANSYS Fluent and Mechanical); compressible air and viscous cochlear fluid | Acoustic wave equation coupled to the solids (meshed in COMSOL) | **Three-dimensional potential flow on 12.3 million tetrahedra** with Stokes boundary-layer shear |
| **Active amplification** | Level-dependent double pole of the Zweig impedance with delayed-stiffness feedback (up to about 35 dB of gain) | Learned from the transmission line; tanh activations | None; passive (active outer-hair-cell mechanics named as future work) | None; passive viscoelastic and elastic materials | Passive anisotropic elastic basilar membrane | **Zweig delayed stiffness with Verhulst velocity-dependent pole compression**; 26.6 to 46.0 dB of gain from 1 to 8 kHz, compressing from 0.99 to 0.33 dB/dB above 20 dB SPL |

| Dimension | 1D transmission-line periphery model | Deep-learning forward surrogate | Passive 3D fluid-structure model | Blast-transmission models | Structural-lesion model | Cochlear Wavefield Tomography (this study) |
|---|---|---|---|---|---|---|
| **Cellular resolution** | 1,000 sections; no cellular boundaries | None | No cellular structures; basilar membrane as an anisotropic solid | Organ of Corti sub-model (390 × 107 × 102 µm) with 15 linear elastic outer hair cells, driven one way by the macroscale model (2025) | No cellular structures | **4,593 graded sections; survival per section at 400 outer hair cells per mm** (about 13,400 on DELTA) and 100 inner hair cells per mm |
| **Transduction and neural stage** | Altoè et al. biophysical inner hair cell with basolateral $K^+$ currents; three-store diffusion synapse; 19 fibers per characteristic frequency | None; basilar-membrane displacement only | None | None | None | **Altoè-Verhulst inner hair cell with basolateral $K^+$ currents and BEZ2018 ribbon synapses** across 599 characteristic-frequency channels of 19 fibers |
| **Electrophysiological endpoints** | ABR waves I, III and V; EFR magnitude; otoacoustic emissions | None | None | None | None | **Cochlear microphonic, summating and action potentials; ABR waves I, III and V; computed audiogram** |
| **Middle ear** | First-order bandpass filter (0.6 to 4 kHz, 18 dB gain) | None | None; prescribed inlet velocity | Ear canal, eardrum, ossicles and ligaments (2021, 2023); none in the 2025 sub-model | None; 80 dB sound pressure at the oval window | **Ear canal and two-port middle ear** (55.0 $mm^2$ eardrum, lever ratio 1.30, annular ligament), deconvolved by two-pass wideband tympanometry |
| **Solver** | Time domain; coupled ordinary differential equations per section | GPU inference, 7.27 ms per window | Per-frequency solution, 100 Hz to 17 kHz | Time domain; partitioned two-way coupling, 1 µs step | Frequency response | **Time domain; adaptive Dormand-Prince at 100 kHz**; 256 ears per batch |
| **Verification and credibility** | Comparison with normal-hearing and hearing-impaired reference data | L1 loss against transmission-line output | Mesh-independent within 2 percent; NRMSE under 5 percent against Yao et al. | Middle-ear pressure, eardrum and footplate displacement against temporal-bone blast data; organ of Corti sub-model not validated | Comparison with published temporal-bone data; no mesh study reported | **ASME V&V 40 and the FDA 2023 guidance**: mass conservation to $10^{-13}$, independent full three-dimensional model to $1.8 \times 10^{-11}$, ASTM F2504 middle-ear band |
| **Inverse imaging from ear-canal recordings** | None | None (differentiable forward surrogate) | None | None | None | **Blinded CWT Reader Engine**: lesion pairs 0.30 mm apart separated and single lesions placed to a median 3 to 7 µm on a sealed bank of 480 ears |
| **Pathology scope** | Characteristic-frequency-dependent cochlear gain loss; synaptopathy; inner hair cell loss | Normal hearing | Normal hearing | Blast overpressure transmission (about 183 dB SPL); eardrum strain against an injury threshold | Basilar-membrane rupture and thickening; round-window sclerosis; perilymph fistula | **Outer hair cell, inner hair cell, synaptic and strial loss; conductive pathology; intracranial pressure; cryoprotectant perfusion** |
| **Stated limitation** | 319.5 s per 1 s stimulus in the Osses Vecchi benchmark; no three-dimensional anatomy | One parameter set; most accurate below 80 dB | Passive and linear elastic; no outer-hair-cell amplification | One blast level; organ of Corti sub-model not validated | Cochlea only; no outer or middle ear | Conductive operating envelope of 22 of 48 lesions behind 10 dB fixation and 15 of 48 behind 20 dB effusion (compound read); population outer-hair-cell micromechanics |

**Table S19. Cryptographically sealed benchmark performance scorecard.** Each row summarizes a sealed test set evaluated by the locked CWT Reader Engine in the stated reconstruction mode, with blinded scoring against cellular ground truth. The 9,572 reads of the sealed resolution bank are the individual reconstructions of one blinded evaluation, unblinded and scored once. Benchmarks 1 and 2 hold 84 lesions and 12 intact ears, read by back-projection against a healthy template and in session mode against the ear's own baseline. Benchmark 3 is the cellular motor census of the reference anatomy (12 ears, 7 visits each; specificity counted over intact visits). Benchmark 4 covers the five held-out donor specimens read by the DELTA-trained session reader with per-ear adaptation, unadapted against adapted, and with laser Doppler vibrometry (LDV) middle-ear deconvolution as the in-silico reference; its location error is given in octaves of characteristic frequency. The sealed resolution banks read 480 ears on 12 builds with each build's own model, through DELTA's model without retraining, and with the back-projection comparator. Bank C holds first-visit ears with no earlier recording, read with the 70 dB SPL suppressor-tone eraser; bank D holds 228 ears read by Dispatcher D1 (passive listening for ringing ears, exact scattering at 25 dB SPL in the middle turn and 45 dB SPL at the apex, eraser for first visits; registered hypothesis). Where a column does not apply, the cell gives the test set's own endpoint (working-cell error, ears right, place error); n/a, not applicable.

| Test Set | Virtual Cohort / Signal Count | CWT Reader Engine Mode | Lesion Sensitivity (≤ 2 mm) | Spatial Precision (≤ 1 mm) | Median Location Error | Specificity (Intact Ears Free of False Detections) | Unmatched False Detections |
|---|---|---|---|---|---|---|---|
| **Benchmark 1 (transient broadband click excitation)** | $N$ = 80 ears / 160 signals | Back-Projection (Healthy Template) | 81% (68 of 84) | 64% (54 of 84) | 0.30 mm | 100% (12 of 12) | 7 false detections |
| **Benchmark 2** | $N$ = 80 ears / 800 signals | Session Mode (Own Baseline) | 82% (69 of 84) | 71% (60 of 84) | 0.40 mm | 100% (12 of 12) | 3 false detections |
| **Benchmark 3 (Middle)** | $N$ = 12 ears × 7 visits | Cellular Motor Census | Working-Cell Error: 14% (narrow), 25% (paired) | n/a | n/a | 100% (24 of 24 intact visits) | 0 false detections |
| **Benchmark 3 (Apex)** | $N$ = 12 ears × 7 visits | Cellular Motor Census | Working-Cell Error: 9% (narrow), 22% (paired) | n/a | n/a | 100% (24 of 24 intact visits) | 0 false detections |
| **Benchmark 4** | $N$ = 5 Donor Specimens / 240 signals | Session Mode (DELTA-trained, per-ear adapted) | 80% (169 of 210) | n/a | 0.079 octave | 73% (22 of 30) | 61 false detections |
| **Benchmark 4, paired** | $N$ = 5 Donor Specimens / 400 ears read by both readers | Session Mode, unadapted against per-ear adapted | 82% to 72% (344 to 302 of 420) | n/a | n/a | 13% to 73% (8 to 44 of 60) | 682 to 132 false detections (81% fewer) |
| **Benchmark 4 (LDV middle ear)** | $N$ = 5 Donor Specimens / 72 signals | Session Mode with LDV middle-ear deconvolution (per-ear adapted) | 95% (19 of 20) | n/a | 0.062 octave | 63% (25 of 40) | 15 false detections |
| **Sealed resolution bank (own model)** | $N$ = 480 ears on 12 builds / 9,572 reads | Exact-Scattering Reconstruction (each build's own model) | Middle-turn single lesions read as one: 100% (68 of 68) | Pairs 0.30 mm apart split: 89% (16 of 18) at 4 s, 100% (18 of 18) at 64 s | 3 µm (64 s), 7 µm (4 s) | 100% (96 of 96 middle-turn intact reads) | 17 (4 s) and 35 (64 s) focal answers in 316 off-window reads |
| **Sealed resolution bank (reference model)** | $N$ = 440 ears on 11 builds | Exact-Scattering Reconstruction (DELTA's model, no retraining) | Middle-turn single lesions read as one: 77% to 83% (49 to 53 of 64) | Pairs 0.50 mm apart split: 100% (6 of 6) | 24 µm (64 s), 48 µm (4 s) | 100% (88 of 88) | n/a |
| **Sealed resolution bank (comparator)** | Same recordings | Back-Projection (each ear's intact twin) | Middle-turn single lesions found: 78% to 84% (53 to 57 of 68) | No pair split (0.05 to 1.0 mm) | 49 to 436 µm per build | 100% (96 of 96) | n/a |
| **Sealed first-visit bank C (tone erasure)** | $N$ = 72 ears on 6 builds (12 per build), no earlier recording | Exact-Scattering Reconstruction with the 70 dB SPL suppressor-tone eraser (answered once, scored once) | Middle turn, cross-model: 10 of 30 found (focal, within 100 µm); same-model 3 of 6; apex 1 of 10 and 2 of 2 | Registered median line (100 µm) met | 31.7 µm cross-model, 6.4 µm same-model (middle turn) | Intact ear-windows silent: 38 of 45 cross-model, 9 of 9 same-model | 7 focal strays in 45 cross-model intact ear-windows |
| **Sealed master bank D (Dispatcher D1 against the frozen reader)** | $N$ = 228 ears on 6 builds: 190 cross-model and 38 same-model; baseline and first visits | Dispatcher D1: passive listening, 25 dB SPL middle-turn and 45 dB SPL apex exact scattering, eraser for first visits (answered once, scored once; registered hypothesis supported) | Ears right: 127 of 190 (66.8%) against 43 of 190 (22.6%) cross-model; 32 of 38 (84.2%) against 10 of 38 (26.3%) same-model | Baseline singles right: 60 of 70 against 18 of 70 cross-model; 14 of 14 against 5 of 14 same-model; first-visit singles 26 of 45 and 8 of 9 against 0 | n/a | Intact baseline ears silent: 20 of 20 cross-model, 4 of 4 same-model; intact first visits silent 12 of 20 and 4 of 4 | Exact McNemar $P = 1.03 \times 10^{-25}$ (84 against 0 discordant ears) cross-model; $P = 4.77 \times 10^{-7}$ (22 against 0) same-model |

| **Test Set** | **Virtual Cohort / Signal Count** | **CWT Reader Engine Mode** | **Lesion Sensitivity (≤ 2 mm)** | **Spatial Precision (≤ 1 mm)** | **Median Location Error** | **Specificity (Intact Ears Free of False Detections)** | **Unmatched False Detections** |
| --- | --- | --- | --- | --- | --- | --- | --- |
| **Perturbation arms of the first-visit eraser (bank C ears)** | $N$ = 12 perturbation arms plus the unperturbed arm | Eraser with compression slope 0.3, knees 6 dB lower, efferent gain drift of 2 to 5 percent, ligament ×1.2, tone level ±3 dB, doubled roughness | 7 to 8 of 10 cross-model lesions found in 8 of 12 arms (unperturbed 7 of 10) | n/a | 17.5 to 53.4 µm (unperturbed 33.5 µm) | At most 1 stray in 5 intact ears in those 8 arms | At three times the noise the reader withholds localization |
| **Sealed effusion rheometry bank** | $N$ = 130 ears on 5 held-out specimens (90 with effusion); 26 DELTA development ears | Probe alone, tympanic reference plane fitted (frozen on DELTA) | Mass within 25%: 100% (90 of 90); damping within 25%: 91% (82 of 90) | n/a | n/a | 100% (40 of 40 ears without effusion not called effusion) | 0 false effusion calls |
| **Third-window benchmark (held-out ZETA)** | $N$ = 160 ears per noise level (20 window, 140 controls), 5 noise levels | Two-visit rule fixed on DELTA, read once | Window ears called: 100% (20 of 20) up to 1.83× the noise floor; 95% (19 of 20) at 3× | Area order 100% (10 of 10) | n/a | 100% (140 of 140 at every noise level) | 0 false window calls |

**Table S20. FDA 2023 computational credibility evidence matrix.** CWT-Auris carries credibility evidence in Categories 1 to 3 and 5 to 8 of the FDA 2023 guidance on assessing the credibility of computational modeling and simulation in medical device submissions, and covers the three evidence groups the guidance recommends: code verification, calculation verification, and validation against human data. Prospective bench validation of the CWT probe and Category 4 form the protocol of the first-in-human feasibility study.

| FDA Evidence Category | Verification and Validation Protocol | Quantitative Evidence on Record | Verification Source |
| --- | --- | --- | --- |
| **1 Code Verification** | Potential-flow Laplace solver vs. analytical closed forms | Rectangular duct potential flow: $M$ error 0.04% (Frobenius); Plug flow: $M$ and $B$ residuals $< 10^{-13}$; $M$ symmetric positive-definite | Solver verification |
| | Independent computational references (full three-dimensional reference ear, laser Doppler vibrometry comparator) | Independent full three-dimensional model matches CWT-Auris to within $1.8 \times 10^{-11}$; graphics processing unit and central processing unit calculations agree to better than $10^{-12}$; wideband-tympanometry middle-ear transfer function within 0.081 dB of the laser Doppler vibrometry comparator | Independent 3D verification; optical comparator |
| | Linear middle-ear deconvolution | Stapes velocity recovery residual $3 \times 10^{-14}$; added 1000 N/m eardrum stiffness recovered as 1000 N/m (ratio 1.000) | Middle-ear deconvolution verification |
| | Reflecting probe vs. closed-form transfer function | Transfer function $H_0/(1 - r(H_0 - 1))$ matched within 0.3% to 5.0% across 25 Hz to 20 kHz | Probe calibration study |
| | ECochG dipole lead field & electrode recovery | Lead-field zone columns matched to $1.0 \times 10^{-13}$; spatial attenuation $\lambda$ = 7.0 mm and gain 3.7 recovered; IHC survival 0.3 returned as 0.302 (279.0 cells lost against a true 280); intact ear 0.0 cells lost (true electrode) | IHC census verification |
| | Synapse depletion and nerve signal scaling | 50% synapse survival exactly halves nerve trace and ABR Wave I amplitude sample-for-sample; CM and SP potentials remain bit-identical | ECochG verification |
| | Multi-threaded batched computation engine | Batched multi-ear execution output matches single-ear execution bit-for-bit across DELTA and ALPHA specimens | Batch execution verification |
| | Exact Woodbury perturbation vs. direct solve | Perturbed admittance solves agree with direct solves to $10^{-15}$; the CWT Reader Engine matches the exact solve within 7 × reference-table rounding; the kernel cutoff at $10^{-4}$ bounds the added error at $8.8 \times 10^{-4}$ | Solver verification |
| **2 Model Calibration** | Passive basilar-membrane section stiffness | Calibrated per build; peak response matches Greenwood place within −0.0001 to +0.0002 basilar-membrane length | Place calibration |
| | IHC receptor potential to synapse scaling | Fixed DC (× 2.50) and AC (× 1.64) gain factors calibrated to BEZ2018 hair-cell potential range | Neural chain calibration |
| | Far-field ABR conduction delays | Synaptic delay 0.80 ms; conduction delays 0.35, 0.60, 1.10 ms yield ABR Waves I, III, V at 1.50, 3.70, 5.70 ms (70 dB click) | Neural chain calibration |
| | ECochG hair-cell voltage scaling | Scaler $3.26 \times 10^{-5}$ yields intact click SP/AP ratio of 0.22 at 120 dB peSPL | ECochG calibration |
| | Un-fitted biophysical parameters | Uniform partition mass 2.745 $kg/m^2$ (Verhulst 2018 basal value); middle-ear parameters from human literature norms | Forward Physics Core; normative ranges cross-checked against Kwacz et al. (*66*) and Dobrev et al. (*65*) |
| | Linear probe level and prestin compression threshold | Compression negligible across 15 to 25 dB SPL and 3.6 to 66% at 35 dB SPL (16 to 66% in the middle turn); probe set to 25 dB SPL, at about 1.33 × cost in two-point resolution | Dynamic range study |
| **3 Bench Test Validation** | Stapes velocity per eardrum sound pressure (previously generated human temporal-bone data) | 0.128 to 0.140 mm/s per Pa at 250 to 500 Hz; 0.052 to 0.066 mm/s per Pa at 1 to 2 kHz; 0.0011 mm/s per Pa at 10 kHz | ASTM F2504 comparison |
| | Middle-ear chain quasi-static stiffness (normal vs. stiffened) | Normal: 250 N/m (modeled) vs. 200 to 500 N/m (empirical); Pathologic (+1000 N/m): 1250 N/m (modeled) vs. 1000 to 2500 N/m (empirical) | Dobrev et al. (*65*); Kwacz et al. (*66*) |
| | Prospective physical benchtop comparator | Physical bench validation of the CWT probe precedes the first-in-human feasibility study | Bench, before the first-in-human feasibility study |
| **4 In Vivo Validation** | Living animal / human clinical comparator | Planned first-in-human feasibility study | First-in-human feasibility study |
| **5 Population-Based Validation** | Middle-ear forward pressure gain (vestibule / drum) | +20.8 to +33.7 dB across 250 Hz to 4 kHz | Middle-ear validation |
| | Ear-canal power reflectance | 0.57 to 0.99 across 250 Hz to 10 kHz | Middle-ear validation |
| | Intact-ear absolute neural thresholds | 13.7 to 28.5 dB SPL across 1 to 8 kHz (20 spikes/s neural threshold criterion) | Neural threshold study |
| **6 Emergent Behavior** | Lesion echo delay vs. longitudinal position | Echo arrival delay grows monotonically from 0.43 ms at 8 mm to 12.21 ms at 28 mm, matching the tuning dependence of human emission delays (*105*) | Lesion place sweep |

| FDA Evidence Category | Verification and Validation Protocol | Quantitative Evidence on Record | Verification Source |
| --- | --- | --- | --- |
| | Echo peak frequency vs. longitudinal position | Dominant reflection frequency matches characteristic place frequency from 8 mm to 26 mm | Lesion place sweep |
| | Structural scattering in active 3D geometry | Sub-0.2 mm surface mesh features produce active coherent backscatter fine structure (±53% active $Z_{\text{coch}}$ ripple) | Place calibration; severity grid |
| | Spontaneous emissions at sharp lesion steps | Deep focal lesions (0.10 mm, 90% loss) trigger spontaneous limit-cycle tones in 9 of 9 lesioned ears (0 of 14 intact control recordings); at 25 dB SPL, 39 of 73 lesioned ears ring (every narrow pair at the base, 15 of 16 in the middle turn, none at the apex); the unstable linear pole predicts the tone within one 25 Hz bin (5.4 to 5.6 kHz at 9 mm, 2.15 to 2.175 kHz at 15 mm) | Limit-cycle study; stability analysis |
| **7 Model Plausibility** | Governing physical equations | 3D fluid mass $\mathbf{M} = \rho\,\mathbf{G}^{\mathrm{T}}\mathbf{K}^{-1}\mathbf{G}$ ; Stokes wall shear $\mathbf{B} = \mathbf{\Phi}^{\mathrm{T}}\mathbf{S}\mathbf{\Phi}$ ; Zweig delayed stiffness; Altoè-Verhulst IHC; BEZ2018 ribbon synapse | First-Principles Physics |
| | Physical model assumptions | $\rho$ = 1000 $kg/m^3$; $\nu$ = $0.7 \times 10^{-6}$ $m^2/s$; uniform $m_{\text{BM}}$ = 2.745 $kg/m^2$; basilar-membrane width 0.10 to 0.50 mm; lumped middle ear; absorbing probe | Forward Physics Core |
| **8 Calculation Verification & Uncertainty Quantification** | Basilar-membrane mesh convergence (4,593 vs 3,063) | Peak gain within 0.07 dB; peak phase within 0.011 cycles; $Z_{\text{coch}}$ within 2.6% across 250 Hz to 8 kHz | Mesh convergence |
| | Multi-specimen mesh convergence ($Z_{\text{coch}}$ at 8 kHz) | ALPHA 0.8%, GAMMA 1.7%, ETA 3.7%, EPSILON 5.0%, ZETA 6.5% | Cross-specimen convergence |
| | Time-domain vs. frequency-domain parity | −0.30 dB at 1 kHz; −0.52 dB at 4 kHz (0 dB SPL input) | Time-frequency parity |
| | Perilymph viscosity sensitivity ($\nu$ × 0, × 10, × 100) | Preserves active gain signs across all viscosity scales; Stokes layer attenuates short-wave numerical instability | Viscosity sensitivity |
| | Cross-build anatomical floor (surface vs. voxel) | Third-octave audiogram threshold disagreement: median 0.5 dB, 2.7 dB at 95th percentile | Cross-build floor check |
| | Information-channel ablation (pressure vs. velocity vs. laser) | Velocity channel adds <1% to two-point resolution; umbo LDV adds <0.5%; 8 kHz and 16 kHz bands at the same level per Hz give identical spatial resolution | Channel ablation study |
| | Different partition physics in the inverter (five-mode viscous plate) | Cross-model middle-turn singles 28 µm median (13 of 15) against 23 µm (12 of 15) with the engine operator; middle 0.50 mm pairs 2 of 2, broadband apical 0.50 mm pairs 0 of 2; 0 strays; read on banks whose truth had been opened | Reader physics substitution |
| | Nonlinear time-domain Gauss-Newton refinement of cross-model answers | Median move 8 µm in the middle turn at 4 s (place error 56 to 53 µm) and 0 to 1 µm at the apex; 49 µm in the middle turn at 64 s (32 to 40 µm); 253 reads on banks whose truth had been opened | Linearization check |
| | Thermal forcing (fluctuation-dissipation) | On the passive partition the thermal force lies within 1 dB of $4kT\ \mathrm{Re}\ Y$ in every third-octave band from 0.5 to 8 kHz, with reciprocity and the dissipation identity to $10^{-6}$ | Thermodynamic consistency |
| | Operator reciprocity | Adjoint equals the forward partition operator to $3.9 \times 10^{-14}$ (complex symmetric) on six builds | Operator check |
| | Constitutive saturation substitution (first-order Boltzmann, tanh) | With DELTA's hair-cell saturation replaced by a first-order Boltzmann law of displacement and no refitting, the locked exact-scattering reader finds 85 against 84 percent of lesions at 25 dB SPL and 91.7 percent at the apex; place-error ratios 0.81 to 1.41 at 25 dB SPL and 1.46 to 1.96 at 35 to 45 dB SPL; 0 false detections in intact ears at 35 to 45 dB SPL | Constitutive law check |
| | Model-error weighting $\varepsilon$ | Cross-model 0.50 mm two-point separation holds across $\varepsilon$ 0.10 to 0.40 with 0 false detections in intact ears (five builds, middle turn, 4 s) | Reader weighting check |
| | Engine-operator and resting-pole parity | With section-specific resonant-frequency Stokes wall shear and engine-consistent resting poles, the operator factor is 0.9997 to 1.0004 and the same-model forward-inverse mismatch is 0.05 to 0.9 percent at 15 to 25 dB SPL, at most 0.1 percent on 14 of 24 non-ringing ears | Operator parity check |
| | Cross-anatomical fine-structure budget | The raw cross-model kernel mismatch of 0.6 to 1.3 comes from the specimen's 25 Hz bone fine structure and is absorbed by the $\varepsilon = 0.20$ fit as a 26 to 97 µm place shift; selecting the nearest shape (A, B, H) specimen gives no gain over DELTA (post hoc) | Error budget |
| | Width modes of the partition (1 against 5) | 0.009 dB and 0.0002 cycle in the canal (stapes 0.08 dB) with hair cells on the first mode only; up to 0.77 dB and 0.022 cycle at 1.6 to 4 kHz in the three-dimensional ear with the outer-hair-cell force normalized to the first mode, converged at 3 modes (3 against 5: 0.016 dB, 0.0007 cycle) | Width-mode reduction |
| | Population benchmark, 32 further builds read through the reference operator | Middle-turn singles 13 µm at 4 s (92 of 102 as one) and 12 µm at 64 s; pairs 0.30 and 0.50 mm split in 85 and 100 percent at 64 s; 47 µm on 10 OpenEar shapes against 11 µm on 22 scaled ducts at 4 s; 3 strays in 768 intact reads; true length given to the reader | Population benchmark |

**Table S21. ASME V&V 40 credibility factors of CWT-Auris.** Credibility factors of ASME V&V 40 (*59*) assessed for CWT-Auris in its context of use, the generation of the virtual patient cohort and its CWT probe recordings with sealed cellular ground truth. Model influence is high and decision consequence is low; model risk is medium.

| Credibility Activity | Credibility Factor | Evidence on Record |
|---|---|---|
| **Code verification** | Software quality assurance | Computational provenance records document software versions and SHA-256 hashes of computational inputs and outputs |
| | Numerical code verification | Analytical rectangular duct flow reproduced within 0.04%; plug-flow mass conservation to $10^{-13}$ residual; independent full three-dimensional model matched to within $1.8 \times 10^{-11}$ |
| **Calculation verification** | Discretization error | Basilar-membrane mesh convergence between 3,063 and 4,593 graded sections: peak gain within 0.07 dB, $Z_{\mathrm{coch}}$ within 2.6%; $Z_{\mathrm{coch}}$ at 8 kHz within 0.8% to 6.5% across five specimens |
| | Numerical solver error | Graphics processing unit and central processing unit calculations agree to better than $10^{-12}$; time-domain and frequency-domain responses agree within −0.30 dB at 1 kHz and −0.52 dB at 4 kHz |
| | Use error | The locked chain reproduced 200 of 200 recordings byte for byte |
| **Validation, computational model** | Model form | Six alternative cellular mechanisms (stiffening, added mass, tensegrity, lipid gating, parametric prestin and micro-rotation) under the locked CWT Reader Engine; surface and voxel builds of one anatomy agree to a median 0.5 dB (2.7 dB at the 95th percentile) |
| | Model inputs | Perilymph viscosity scaled ×0, ×10 and ×100; canal length 23.0 to 27.0 mm; an independent structural roughness seed per ear; unfitted parameters from human literature norms |
| **Validation, comparator** | Test samples | ASTM F2504 human temporal-bone normative band; human middle-ear stiffness measurements (*65, 66*); 27 further human temporal bones for geometry |
| | Test conditions | Stapes velocity per eardrum sound pressure from 250 Hz to 10 kHz; normal and stiffened (+1000 N/m) ossicular chain |
| **Validation, assessment** | Equivalency of input parameters | The model is driven and read in the quantity of the ASTM F2504 protocol, stapes velocity per eardrum sound pressure |
| | Output comparison | 0.128 to 0.140 mm/s per Pa at 250 to 500 Hz and 0.052 to 0.066 mm/s per Pa at 1 to 2 kHz, inside the ASTM F2504 band (0.05 to 0.14 mm/s per Pa at 250 to 2,000 Hz); chain stiffness 250 N/m against 200 to 500 N/m |
| **Applicability** | Relevance of the quantities of interest | The validated quantities (middle-ear transfer, characteristic place and echo delay) are the quantities the CWT Reader Engine inverts |
| | Relevance of the validation activities to the context of use | The comparators are adult human temporal bones; the virtual patient cohort is built on six adult human temporal-bone anatomies, five of them held out from the CWT Reader Engine |

**Table S22. Virtual trial cohorts.** In total, 17,768 virtual ears were generated and reconstructed, each a complete configuration of anatomy, lesion profile and recording condition. Each question was answered on its own cohort, generated and sealed separately, and every count in the text refers to one of these cohorts. The total of 17,768 comprises the development, pilot, sensitivity and benchmark cohorts itemized here; the spaceflight series (100 crew members and the 116 subjects with 2,320 sealed follow-up exams), the clinical-envelope dispatcher banks (bank C of 72 ears and bank D of 228 ears), the perturbation arms and the geometric cohorts are reported alongside as separately itemized series. TEOAE, transient-evoked otoacoustic emission.

| Cohort | Composition |
| --- | --- |
| **Multi-reader multi-case screening trial** | 2,928 virtual ears (1,956 with lesions, 877 of them positive on the 20 dB audiogram; 0 excluded; 30 readers per test), repeated under the clinical envelope on a second set of 2,928 ears (850 positive on the 20 dB audiogram), preceded by a 300-ear sizing pilot, twelve 204-ear sensitivity mini-trials and a 153-ear trial on generated cochleae |
| **TEOAE comparison benchmark** | 1,080 sealed ears |
| **Compound middle-ear benchmark** | 1,072 sealed ears |
| **Blind probe re-insertion cohort** | 1,000 ears, for baseline matching and diffuse-loss detection |
| **Sealed held-out anatomical benchmark** | Five donor specimens, 312 signals (240 session-protocol signals and 72 signals with the laser Doppler vibrometry comparator) |
| **Sealed DELTA benchmarks** | 80 ears with 160 signals (transient broadband click excitation), 80 ears with 800 signals (session protocol) and 24 ears across 7 visits (motor census; 12 per region) |
| **Sealed conductive bench** | 168 lesions and 192 intact cochleae behind changed middle ears |
| **Sealed resolution bank (exact-scattering reconstruction)** | 480 ears on 12 builds of the six specimens (40 per build: 14 lesion pairs, 12 single lesions, 4 scars, 4 smooth losses, 4 intact ears and 2 scattered gaps), each with its intact twin, recorded with a broadband and an apex-band chirp and read 9,572 times |
| **Development pool** | 168 ears |
| **Liveness cohort** | 120 ears |
| **Held-out anatomical ears** | 380 ears (76 per specimen) |
| **Edge-sharpness benchmark** | 401 ears |
| **Efferent-reflex benchmark** | 936 ears (13 reflex arms of 72) |
| **Pressure-drift benchmark** | 660 ears (11 arms of 60) |
| **Remodeled-lesion benchmark** | 207 ears |
| **Ear-canal benchmark** | 187 ears |
| **Global twin search** | 1,776 ears |
| **Sealed effusion rheometry bank** | 156 ears: 130 sealed on the five held-out specimens and 26 development ears on DELTA (normal, stiffened eardrum, two fixation grades and effusion mass ×5, ×15 and ×45 by damping ×2, ×10 and ×45, each with an intact or focal cochlea); not counted in the 17,768 |
| **Third-window benchmark** | DELTA (development, four window areas) and held-out ZETA (0.5 and 2.0 $mm^2$ windows), 160 ears per noise level on ZETA at five noise levels up to three times the probe floor; not counted in the 17,768 |

### Table S23. Biophysical and computational foundations of Cochlear Wavefield Tomography, technical risk reduction and model credibility assessment

| Technical consideration | Governing principle | Methods and supporting evidence |
| --- | --- | --- |
| **1. Tympano-Ossicular Viscoelasticity and Encapsulant Obscuration** | **Rigid-Body Kinematic Dominance and Acoustic Tomography.** Within the audio band (≤10 kHz), the malleus-incus complex rotates about its ligamentous axis and the stapes rocks as a piston in the oval window, with over 99% of middle-ear compliance in the tympanic membrane, the incudomalleolar and incudostapedial joints and the annular ligament. The transfer matrix of this chain is identified in each ear as a lumped mass, resistance and stiffness network by two-pass wideband tympanometry across seven static-pressure steps, the static pressure supplying the information that a single port at ambient pressure lacks, and inverted before the cochlear reconstruction. The chain carries no tonotopic place, whereas each cochlear echo returns from its own place with a group delay scaling from 0.43 to 12.21 ms; middle-ear transfer functions vary slowly with frequency compared with the oscillations of the emission spectrum (*28*). CWT uses time-of-flight phase gating to bypass the otic capsule, analogous to Scanning Acoustic Tomography (SAT) penetrating microchip encapsulants without destructive decapsulation (*135, 136*). | Model credibility was established through calibration against ASTM F2504 normative standards and compared with the twin's laser Doppler vibrometry (LDV) channel (*192, 67*) to within 0.081 dB. Adaptive feed-forward wideband tympanometry (WBT) (*67, 193, 194*) applies −2.6 to +9.7 dB drive equalization, effectively rendering the temporal bone acoustically transparent. In 14 development ears with umbo laser Doppler vibrometry, joint inversion reduced the rms cochlear impedance error behind a stiff ligament from 93.0% to 0.3%. The CWT probe-only tables are non-inferior to the laser on the sealed conductive bench, where 192 intact cochleae sat behind stiffened, effused and fixed middle ears. An independent full three-dimensional ear changes the fluid, the basilar membrane across its width, the eardrum, the ossicles, the round window and the footplate; with its middle ear fitted to human norms (stapes response inside ASTM F2504 at 29 of 31 frequencies), the locked CWT Reader Engine localized a lesion centered at 14.50 mm to 14.33 mm. A linear middle ear between the ear-canal plane wave and the stapes is described exactly by a two-port, whatever the modal vibration of the tympanic membrane or the motion of the ossicular joints; those modes enter the identified matrix elements. Every recording carried a randomized 0.3 dB gain and 1° phase calibration error (0.7 µs at 4 kHz), probe re-seating shifted delay by a median 112 ns, and the own-baseline reconstruction divides out every middle-ear phase that is stable between visits. |
| **2. Coherent Bragg Scattering vs. Diagnostic Noise** | **Generalized Continua and The Flexible Surface Model (*195, 196*).** The historical assumption of a biologically smooth cochlear transmission line is obsolete (*197, 27*). Sub-wavelength micromechanical disorder is documented in human tissue (*26*) and acts as an intrinsic Bragg-scattering lattice (*46*) where micro-discontinuities generate intense Rayleigh wave scattering detectable far beyond linear resolution limits (*134, 136, 198*). Forward-traveling waves reflect coherently off random irregularities in the micromechanics of the organ of Corti within the tall, broad peak of the traveling wave (*27*). Reflection from the peak region is significantly enhanced by the short-wave hydrodynamics, and random impedance perturbations of about 1% reproduce the features of measured stimulus-frequency and transient-evoked emissions (*199*). Reflection-source emissions are recorded in living human ears (*8, 91*). Evoked emissions arise by two fundamentally different mechanisms, linear coherent reflection and nonlinear distortion, and at low sound levels stimulus-frequency and transient-evoked emissions arise by reflection (*28*). In normal-hearing humans the distortion component has nearly constant phase and the reflection component rapidly rotating phase (*104*), so the distortion channel carries no reflection delay. CWT images at 25 dB SPL in the reflection regime and analyzes the two-chirp distortion response as a separate channel, which narrows the response to a single lesion from 2.2 to 2.4 mm to 0.6 to 0.8 mm. The one-dimensional wave formulation captures the long-range fluid coupling of the three-dimensional cochlea: the long-range part of the three-dimensional fluid force propagator is identical to the Green's function of a tapered transmission line (*106*). Human emission group delays are milliseconds long, roughly three times those of cat and guinea pig, consistent with the sharper tuning of the human cochlea (*105*). Coherent scattering occurs off irregularities within the peak with spatial period equal to half the wavelength of the traveling wave (*27*), so each frequency samples one spatial period of the lattice at its own place. Boundary data determine a one-dimensional medium uniquely, locally and for complex, dissipative potentials (*115-118*), and band-limited acoustic data recover a one-dimensional area function in practice (*122*). CWT fits a parametric lesion (center, half-width and depth) at tonotopic places from 8 to 28 mm whose characteristic frequencies lie inside the recorded band; its identifiability is measured directly by the Cramér-Rao bound and the sealed blind reconstructions (row 8), and the own-baseline reconstruction assigns every change between visits to the lesion while the ear's fixed roughness cancels. | Structural imaging is executed at 25 dB SPL to confine mechanics within the linear baseline, extracting the "mass of acoustic information" (*195*) from the scattering lattice. Empirical benchmarks confirmed monotonic group-delay scaling (0.43 to 12.21 ms), proving that CWT's wavefield inversion relies on deterministic, phase-preserved holographic propagation analogous to Scanning Tomographic Acoustic Microscopy (STAM) (*200, 136*). Model roughness reflections are weaker and longer-delayed than human reference observations (21.7 to 36.1 periods against 10.8 to 13.8). Each virtual ear carried an independent roughness seed, and against the ear's own earlier recording the reconstruction found 26 of 30 lesions with no false detection. Individual human emission patterns are stable over years: spontaneous emissions followed for up to 19.5 years drifted in frequency by an average 0.25% per year, and their instabilities often persisted for many years (*201*). Level-ladder chirps detect outer-hair-cell lesions from 11.1 to 26.8 mm without a healthy reference template, and healthy ears with their own random roughness return no false lesion in 96 middle-turn reads of the sealed bank at 4 or 64 s and in 88 intact-ear reads across anatomies. |
| **3. Cellular Amplifier Model Rigidity and The Impedance Cliff** | **Loss of Amplification and Cytolytic Mechanical Collapse.** Outer hair cell death removes the local active amplification that shapes coherent reflection from the surrounding roughness (*27, 28*), and this loss alone changes the returning echo at the lesion place: silencing the amplifier without killing a cell abolishes stimulus-frequency and spontaneous emissions while distortion products can remain almost unchanged (*28*). Human degeneration leaves a scar, the reticular lamina closing over degenerated sensory cells (*26, 202*). Cell death can add | Under classic physics, where dead cells lose amplification without stiffening, 54 of 60 lesions on six specimens clear the ER-10X noise floor, and a 10% cell loss is detected at the base and middle turn (20% at the apex) with zero false detections. Rigorous ASME V&V 40 (*100*) model-form stress-testing replaced standard mechanics with six distinct cellular death models (including dead-cell stiffening and micro-rotation) under a locked CWT Reader Engine: dead-cell stiffening raised the lesion echo by 9.05 dB [8.59, 9.49] on 252 sealed lesions, which |

| Technical consideration | Governing principle | Methods and supporting evidence |
| --- | --- | --- |
| | mechanical contrast (*203*). Under the Pump-Leak Model, the loss of ATP-ase causes osmotic cytolytic rupture (*197*), which locally redistributes cellular tensegrity (*204*) and can stiffen the dead cell, producing a mechanical impedance mismatch comparable to a sub-micron delamination void in an aerospace composite (*136, 135*). | makes the classic forward model the conservative case for echo amplitude, while the locked classic reader found 149 to 151 of them against 206 of 252 in classic ears and 211 under stable micro-rotation coupling. Stiffness remodeling of 0.8 to 1.5 times beneath a lesion leaves detection at 122 to 126 of 183 ears and placement within 0.03 octave. Longitudinal surveillance protocols map these structural breaks against the patient's own baseline and follow the edge of a ringing lesion through its tone at 0.35 to 0.83 Hz per µm of shift. Gradual degeneration is in the sealed census: sloping degenerations and multi-focal lesions across 24 ears and seven visits, with 24 of 24 intact controls correctly identified as negative. A 2% diffuse outer-hair-cell loss is detected in 100% of ears at the CWT probe noise floor, and metabolic and sensory presbycusis are separated in 96 of 108 lost-cell cases. Human presbycusis is the target condition: outer hair cell loss was present in all 21 presbycusic temporal bones of a human series (*205*), and mean outer-hair-cell loss reaches 30 to 40 percent across 0.25 to 8.0 kHz in human cochleae over 60 years (*206*). |
| **4. Isolation of the Living State (Dynamic vs. Static Lattices)** | **Non-Equilibrium Thermodynamics and Dynamic Materials.** Living systems act as dissipative structures operating far from thermal equilibrium, while cadaveric tissue collapses to thermodynamic equilibrium (*204*). According to the Hodgkin-Huxley framework (*207, 197*), only living outer hair cells (OHCs) possess nonlinear, voltage-gated conductance, acting as "time-like discontinuities" (*195*) relative to the linear, passive reflectors of dead tissue. | CWT utilizes sub-threshold nonlinear wavefield isolation (evaluated across 35 to 65 dB SPL ladders) to parametrically modulate the backscatter (*136*). Quantitative assessment of the echo growth compression slope mathematically segregates active cochlear mechanics (median 0.100 dB/dB, at most 0.190) from linear tissue (1.000 dB/dB) across 240 ladders (120 active, 120 linear) with zero overlap; a passive cochlea, which also grows at 1.000 dB/dB, is separated by its echo level (−103.0 against −23.2 dB). |
| **5. Sub-Cutoff 3D Adjoint Mapping and Radiologic Blindness** | **Piezoelectric Bioferroelectricity and Membrane Tension.** The sensory function of the inner ear is governed by transbilayer pressure profiles, membrane tension ($\tau$), and the piezoelectric properties of the cytoskeletal lattice (*208, 204, 209*). Unlike X-ray CT, which measures static electron density and is physically blind to elastic mechanical motility, acoustic wavefields are the exclusive physical probe capable of resolving dynamic cellular elasticity (*136, 134*). | Arc length along the duct is placed on the basilar-membrane centerline traced from each specimen anatomy, translating 1D acoustic arrays into 3D Cartesian coordinates. This bridge was validated in a blind cross-anatomical trial across five held-out OpenEar geometries (*11*), navigating varied modiolar tapers to achieve 80% lesion detection. |
| **6. Static Matrix Perturbation and Nonlinear Multi-Scattering** | **Small-Signal Reflection and Exact Inversion.** At low sound levels, stimulus-frequency and transient-evoked emissions arise by linear coherent reflection, by mechanisms fundamentally different from distortion (*28*), and the distortion component carries nearly constant phase (*104*). Human click-evoked emissions grow almost linearly at the lowest stimulus levels (*91*). The structural reconstruction is performed in this low-level reflection regime, where the localized impedance perturbation ($\Delta Y$) is stationary over the recording, and the wavefield is inverted exactly (*134*) without first-order Born truncation (*49*). Nonlinear growth is measured separately on the 35 to 65 dB SPL ladder (row 4). | The exactness of the low-rank Woodbury solve, which natively accounts for multiple internal reflections (*50*) and dynamic structural acoustic shadowing, was mathematically verified against full direct matrix inversions down to $10^{-15}$ residuals. This avoids the exponential error growth typical of classical inverse scattering methods attempting to map continuous cochlear impedance. |
| **7. Linear Pole Instabilities and Spontaneous Limit Cycles** | **Unstable Partition Poles and Amplitude-Stabilized Standing Waves.** An abrupt structural boundary (>80% loss over <0.2 mm) traps forward-traveling wave energy between the lesion margin and the surrounding healthy partition. The linearized damaged partition acquires an unstable pole, and the nonlinear, dispersive mechanics of the healthy partition stabilize its growth into a localized self-sustained oscillation (*195*), the amplitude-stabilized standing-wave mechanism of spontaneous otoacoustic emissions (*40, 210*). Living human ears sustain such oscillations through fluid viscosity and efferent control: 80% of emitting ears have more than one spontaneous emission, with a median of five per ear (*211*). | Of 73 lesioned DELTA ears recorded at 25 dB SPL, 39 rang: every narrow lesion pair at the base, 15 of 16 in the middle turn and none at the apex. In the six narrow lesions whose linear response grows without limit, the growth frequency of the unstable pole matches the ringing tone within one 25 Hz bin (5.40 to 5.60 kHz for 9 mm basal lesions, 2.15 to 2.175 kHz for 15 mm middle-turn lesions), with perilymph viscosity and Stokes boundary-layer damping in the model. CWT applies Hopf limit-cycle interferometry to these standing waves at steep lesion margins (*40*) and measures their frequency in discrete 25 Hz spectral bins. Ringing at the steepest margins is a model prediction that the first-in-human feasibility study tests directly; the reconstruction does not depend on it, and every lesion that does not ring, including every apical lesion, is reconstructed by the scattering inversion. |
| **8. Two-Point Resolution and Localization Precision** | **Parametric Localization within the Cramér-Rao Bound.** Two-point resolution and the localization of an isolated boundary are distinct quantities. The two-point ceiling scales inversely with the fourth root of the signal-to-noise ratio, and the center of an isolated lesion is fitted within the Cramér-Rao bound (*150*). Ultrasound localization microscopy applies the localization principle of photo-activated and stochastic optical reconstruction microscopy to living human tissue: it images adult human brain vasculature transcranially at a resolution of up to 25 µm, where diffraction-limited imaging resolves one to a few millimeters (*212*), and resolves microvessels in the human liver, kidney, a pancreatic tumor and a breast mass on a clinical scanner (*213*). In classical optics, resolution is dictated by the wavelength; however, in near-field scattering (s-SNOM), resolution is determined by the size of the scatterer (*214*), and acoustic microscopy resolves sub-wavelength discontinuities (*134, 136*). | On the same sealed recordings, standard linear wavefield back-projection placed middle-turn lesions to 0.05 to 0.44 mm under a 2.1 to 3.4 mm hump and separated no pair from 0.05 to 1.0 mm, while CWT's exact-scattering reconstruction separated lesions 0.30 mm apart in 16 of 18 reads after 4 s and 18 of 18 after 64 s, and 0.50 mm apart through another donor's anatomy in all six readable cross-anatomical cases (6 of 12 ears overall). Mirroring the super-resolution mathematics of localization microscopy (PALM/STORM) (*29*), CWT fits the acoustic point-spread function within the Cramér-Rao bound (*150*) to localize isolated single lesions to a median 3 µm after 64 s and 7 µm after 4 s, and 24 to 48 µm across anatomies. The two-point ceiling is 55 to 68 µm in the middle turn, 120 to 149 µm at the base and 139 to 174 µm at the apex. A pair 1 µm apart is fitted as one lesion of twice the depth on every build, and lesions closer than the two-point limit are reported as one unresolved lesion complex. Intact-ear reads return no false lesion in 96 middle-turn reads at 4 or 64 s and in 88 reads across anatomies. |
| **9. Conductive Middle-Ear States** | **Middle-Ear State Readout.** As retroperitoneal ultrasound identifies overlying bowel gas before it reads the organs behind it (*215*), CWT identifies the middle-ear state before it reads | On the sealed compound bench of 1,072 ears, the reconstruction detected 39 to 43 of 48 lesions with the compound front end (39 to 45 with the plain read) behind normal, stiffened-eardrum and stiffened-ligament middle ears; behind fixation and effusion detection falls (compound against plain read, of 48: fixation of 10 dB 22 against 38, 20 dB 10 against 18, 30 dB 4 against 8 of 40; effusion of 10 dB 30 against 26, 20 dB 15 against 19, 30 dB 5 against |

| Technical consideration | Governing principle | Methods and supporting evidence |
| --- | --- | --- |
| | the cochlea: the compound middle-ear readout measures the tympano-ossicular transfer and flags effusion and fixation as conductive. | 16). The compound readout flagged an altered middle ear as conductive in 968 of 1,000 ears and a normal one in 0 of 72, establishing the clinical context-of-use triage boundary (*22*): ears with conductive attenuation below 20 dB or stiffened eardrums proceed under two-pass wideband tympanometry equalization, whereas conductive attenuation of 20 dB or more, effusion or open perforations route to middle-ear management before cochlear tomography. A post hoc re-read with the tympanic reference plane fitted flagged 969 of 1,000, classified the mechanism in 962 of 1,000 and the effusion grade in 431 of 432, and left 164 of 166 intact cochleae (98.8%) free of a lesion report under the conductive triage gate. |
| **10. Multimodal Scope and The Sensorineural Tetrad** | **Diagnostic Scope and Mathematical Subtraction.** CWT is engineered specifically as a structural and micromechanical tomograph of the organ of Corti; it does not claim to directly image neural or central auditory function. Instead, it deterministically isolates these components through an absolute mechanical baseline of OHC viability. | To resolve the full sensorineural tetrad, CWT fuses its spatial mechanical map with far-field electrocochleography (ECochG) (*37, 38*). CWT mathematically subtracts the mapped OHC mechanical state from the global electrical signal and isolates non-mechanical transductive deficits, such as inner hair cell (IHC) death and ribbon synaptopathy, independently of outer hair cell mechanics. Inference is scoped to the middle ear and peripheral cochlea, complementary to behavioral audiometry and neuroimaging for retrocochlear evaluation. |
| **11. In Silico Ground Truth and The Translational Gap** | **The Otological Ground-Truth Paradox and Regulatory-Grade Digital Evidence.** The paradox is stated in the Introduction and the evidentiary route in the Discussion. | The regulatory precedents, credibility evidence and first-in-human feasibility study endpoints are reported in the Supplementary Text and in Table S1, Table S20 and Table S21. |

**Table S24. Inner-hair-cell census through round-window and ear-canal electrocochleography.** DELTA's patients read with the true OHC map and the electrode fitted to each ear; the ear-canal electrode sees the click action potential 20 dB below the round window. Single-sweep noise is in clinical microvolts referred to a stand-in 10 μV round-window click action potential, because the model's ECochG is right in ratios (click SP/AP 0.22), not in absolute volts; the model's nerve trace takes each channel's rate against its own first sample, and click readings are taken 1 to 5 ms into the run. The registered hypothesis that IHC-only and synapse-only ears are each classed right in at least 80 percent at some count up to 4,000 sweeps was not supported: the two classes never reach 80 percent at the same count (69 and 84 percent at 2,000 sweeps, 75 and 73 percent at 4,000). The registered hypothesis that the ear canal needs at most 100 times the round window's sweeps was supported: the canal reaches the round window's 250-sweep median IHC error of 8.2 cells at 4,000 sweeps. The census rows carry an intact-ear baseline offset (113 to 117 cells at the round window, 49 and 26 at the ear canal) that lowers IHC-only classification to 8 percent at the round window under 5 μV noise; the fitted zone solver reads intact ears at a median 0 cells lost on DELTA development ears, and a per-place tone-burst reader finds 90 percent of 2 mm basal and 67 percent of middle-turn synapse-loss zones at 1,000 sweeps (R1.3). Across anatomies (GAMMA and ZETA patients read with DELTA as the model ear) the census specifies matched anatomy at both electrodes, since the unmatched projection gives median IHC errors of 28 to 102 cells. AP, action potential; ECochG, electrocochleography; IHC, inner hair cell; OHC, outer hair cell; SP, summating potential.

| Electrode | Single-sweep noise | Sweeps | IHC count error, median (90th percentile), cells | Intact ears, median cells read as lost | Classed right, IHC-only / synapse-only ears |
|---|---|---|---|---|---|
| Round window | None | None | 2.5 (9.4) | 113 | 42% / 73% |
| Round window | 5 μV | 4,000 | 3.9 (25.9) | 117 | 8% / 76% |
| Ear canal | None | None | 3.1 (24.6) | 49 | 83% / 100% |
| Ear canal | 5 μV | 4,000 | 5.5 (35.8) | 26 | 75% / 73% |
| Ear canal | 5 μV | 16,000 | 4.7 (22.4) | 14 | 92% / 76% |

**Table S25. Current inner-ear drug and gene delivery modalities, comparative translational bottlenecks, qualifying surrogate endpoints, and CWT readouts.** Bottlenecks and endpoints in current use are as reported in the cited reviews; CWT entries are results of this virtual clinical trial; solute transport under focused acoustic motion was computed with a one-dimensional advection-diffusion-clearance model driven by the computed basilar-membrane motion. AAV, adeno-associated virus; ABR, auditory brainstem response; ECochG, electrocochleography; LC-MS, liquid chromatography-mass spectrometry.

| Delivery modality | Translational bottleneck | Endpoint in current use | Missing surrogate endpoint | CWT readout |
| --- | --- | --- | --- | --- |
| **Intratympanic and round-window delivery** (*158, 216*) | Passive diffusion across the round-window membrane is often insufficient for hydrophilic, large or negatively charged molecules such as gene therapy vectors; the human membrane is about 60 μm thick against 10 μm in rodents (*216*); concentration falls steeply from base to apex along the duct (*158*). | Drug concentration in sampled perilymph (LC-MS), histology for safety and ABR thresholds for efficacy, across 89 in vivo studies and clinical trials (*216*). | Where along the duct the drug acts, and which cells respond, in the living ear. | CWT maps outer-hair-cell survival along the duct from 8 to 28 mm (R1.1). Focused acoustic motion does not improve delivery: at 30 to 70 dB SPL round-window solute transport stays diffusion-limited (at most 1.11 times diffusion at the target after 24 h; R3). |
| **Surgical intracochlear routes** (catheters, cochleostomy, modiolar injection, venting) (*217*) | Delivery to the scalae and the spiral ganglion through an opened cochlea; lower post-implant impedances with shorter catheter insertion indicate trauma with deeper insertion (*217*). | Implant impedance and audiometry. | The boundary of surviving tissue before insertion. | Lesion half-widths to within 1 to 5 μm (R1.1), and the residual-hearing boundary carried onto clinical CT within a 0.11 to 0.24 mm coordinate budget (R3). |
| **Functionalized nanoparticles** (prestin-targeting peptides, stimuli-responsive carriers) (*218*) | Selective outer-hair-cell delivery depends on prestin on the target cells (*218*). | Peptide binding by flow cytometry; uptake by histology (*218*). | Whether working prestin motors remain at the target place. | The compression slope reads motor competence place by place, a median 0.100 dB per dB (at most 0.190) in active tissue against 1.000 in linear tissue (R1.3). |
| **Gene therapy and regeneration** (AAV vectors, otoferlin, hair-cell regeneration) (*54, 219, 220*) | The cochlea is a surgically inaccessible end-organ, which limits repeated biopsy and direct histological evaluation (*219*); many vector studies dose neonatal mice at P0 to P2 (*220*). | ABR and audiometric thresholds. | A census of surviving cells for candidacy and follow-up. | Outer hair cells counted to within 9 to 14 percent on DELTA (20 to 39 percent against the ear's own baseline across anatomies) and inner hair cells to 4 percent (noise-free, near-field round-window ECochG; 100 percent, 89.9 cells, at 5 percent single-presentation noise; ear-canal electrode at 4,000 sweeps, median 5.5 cells per lesion on the matched anatomy), synaptic loss separated from hair-cell loss (R1.2, R1.3); 24 of 24 changed sessions caught with 0 of 108 false positives (Supplementary Text). |

**Table S26. Image-guided cochlear implant planning compared with Fusion CWT-CT.** CT-based cochlear implant planning pipelines, as reported in each study, compared with Fusion CWT-CT. Abbreviations: CT, computed tomography; ST, scala tympani; SV, scala vestibuli.

| Approach and study | Input and target | Reported accuracy or scale | Surviving sensory cells | Frequency map |
| --- | --- | --- | --- | --- |
| **Automatic electrode localization** (image-guided cochlear implant programming), Zhao et al. 2018 (*163*) | Post-operative CT; electrode contact positions | Mean 0.13 mm (maximum 0.36 mm) against micro-CT | Not measured | Population place map |
| **Two-level 3D U-Net segmentation** (image-guided cochlear implant programming), Zhang et al. 2019 (*161*) | Clinical CT; ST, SV and modiolus | Dice 0.83 to 0.87; mean point-to-point surface error 0.52 to 0.54 mm | Not measured | Population place map |
| **Synchrotron-trained deep-learning ensemble**, Micuda et al. 2026 (*164*) | Clinical scans; ST and SV | Dice 0.89 after training on 4,880 augmented scans | Not measured | Not addressed |
| **Automated clinical CT segmentation**, Siebrecht et al. 2024 (*165*) | Clinical CT; cochlear lumen | 648 scans; first 1.5 turns of the cochlea | Not measured | Not addressed |
| **Anatomy-based electrode insertion**, Spahn et al. 2024 (*166*) | Pre-operative CT duct length; basal contact place | Basal contact within 0.06 ± 0.37 mm of a planned 8.25 kHz place in ten human temporal bones | Not measured | Population frequency map applied to the measured duct length |
| **Fusion CWT-CT** (this study) | Ear-canal recording carried onto clinical CT; lesions, surviving cells and tonotopy | Coordinate budget 0.11 to 0.24 mm from 5 to 25 mm along the duct; clinical CT lumen against micro-CT, median Dice 0.944 on 22 bones | **Surviving outer hair cells and the residual-hearing boundary**, read from the ear canal | **The patient's own map**, with single lesions placed to a median 3 to 7 µm (24 to 48 µm across anatomies) |

### Table S27. Spaceflight otoacoustic emission monitoring compared with Cochlear Wavefield Tomography

| Feature | Conventional Spaceflight OAE (Jasien 2022) | Cochlear Wavefield Tomography (CWT) |
| --- | --- | --- |
| **Output Metric** | Relative, unitless phase drift (conglomerate zero) | Calibrated stapes boundary stiffness & physical pressure estimate; tilt-calibrated ICP change to 1.49 mmHg mean absolute error (0.53 mmHg on the development arm with both ears read apart and averaged; 0.43 to 1.41 mmHg across aqueduct gains of 0.4 to 1.0); day-night cycle amplitude +5.93 against +6.45 mmHg true, detected in 97.0% of persons at 5% false flags; median reading range 0.0 to 93.8 mmHg (per person, upper edge 65.7 to 211.6 mmHg); engine values are the upper bound of the incompressible round-window model; three-dimensional anchor with a compliant round window, 3.78 mmHg, limits about ±9 mmHg |
| **Middle-Ear Pressure Artifacts** | **Confounded:** Tympanic stiffening mimics or obscures intracranial pressure variations (such as the 9° LBNP artifact) | **Deconvolved:** Inverts middle ear ($T_{ME}^{-1}$); rms cochlear impedance error behind a stiff ligament reduced from 93.0% to 0.3% |
| **ISS Cabin Noise (72 dBA)** | Vulnerable (discarded 43 bands with SNR < 6 dB) | 14 to 16 of 60 lesions found under 72 dBA cabin noise (35 to 38 of 60 in quiet hypobaric air; 0 to 1 of 60 with a leaky seal); under +6 dB probe noise, AUC 0.959 at laboratory seating with an absorbing probe (20 dB audiogram reference) and 0.475 with a reflecting probe |
| **Probe Motion / Depth** | Requires duplicate manual reseating; high data rejection | Dynamic forward-pressure calibration (112 ns delay tolerance) |
| **Cochlear Fatigue / TTS** | Signal abolished upon loss of active outer-hair-cell amplification | Separates active OHC gain from passive stapedial hydrostatic load |
